# Pre-analytical stability of 131 plasma neurological and inflammatory proteins measured by NULISA: Implications for Multi-Centre Clinical Studies and Clinical Care

**DOI:** 10.64898/2026.12.23.26371108

**Authors:** Doris Chatfield, Owen Swann, Soraya Ebrahimi, Amir Abbas-Hashemi, Vivek Muralidharan, Margherita Tecilla, Virginia Newcombe, Lucia Li, Neil Graham, Amanda Heslegrave, Henrik Zetterberg, David J Sharp, David Menon, Edward Needham, TBI-REPORTER Biomarker Group

**Affiliations:** Department of Medicine, University of Cambridge, Cambridge, UK; UK Dementia Research Institute at UCL, London, UK; Department of Brain Sciences, Imperial College London, London, UK; UK Dementia Research Institute Centre for Care Research and Technology, Imperial College London, London, UK; Department of Neurodegenerative Disease, UCL Queen Square Institute of Neurology, London, UK; Department of Psychiatry and Neurochemistry, Institute of Neuroscience and Physiology, Sahlgrenska Academy at the University of Gothenburg, Mölndal, Sweden; Clinical Neurochemistry Laboratory, Sahlgrenska University Hospital, Mölndal, Sweden; Department of Pathology and Laboratory Medicine, University of Wisconsin School of Medicine and Public Health, Madison, WI, USA; Wisconsin Alzheimer’s Disease Research Center, University of Wisconsin School of Medicine and Public Health, Madison, WI, USA; Centre for Brain Research, Indian Institute of Science, Bangalore, India; Department of Clinical Neurosciences, University of Cambridge, Cambridge, UK

**Keywords:** Biomarkers, cytokines, neurological disease, traumatic brain injury, pre-analytical stability

## Abstract

**Background:** Blood-based protein biomarkers of neurological injury and inflammation are increasingly used in clinical research, and several are now transitioning into routine care; however, the stability of many of these proteins under real-world, sub-optimal processing conditions is poorly characterised.

**Methods:** In this prospective, within-participant study, six EDTA samples were drawn from each of 13 patients with traumatic brain injury (TBI) and processed under six protocols varying temperature (ice vs room temperature) and time to centrifugation (15 minutes to 24 hours). 131 proteins were quantified in plasma using the NULISAseq CNS Disease Panel 120. Stability was assessed by intraclass correlation coefficient (ICC), coefficient of variation (%CV) and median change relative to the reference protocol (15 minutes on ice).

**Results:** Most proteins were remarkably stable: 70/131 (53%) had an ICC >0.9 and 95/131 (73%) a %CV <20%. Workhorse biomarkers such as NfL, GFAP, IL-6 and IL-10 showed %CVs of 5-10%. After one hour on ice, 123/130 proteins remained within 20% of reference, falling to 81/130 after 24 hours at room temperature. A minority (including ANXA5, IL-1β, CD40LG and BDNF) were markedly affected by delayed processing.

**Conclusion:** Most plasma proteins tolerate delayed processing. However, a small subset require strict pre-analytical handling, with implications for multi-centre studies and clinical care.

## Introduction

The measurement of blood-based protein biomarkers of neurological disease and inflammation is increasingly being incorporated into clinical research, with analytes such as neurofilament light, phosphorylated tau species, and inflammatory mediators serving as key surrogates of underlying pathophysiological processes, including brain injury, proteinopathy, and dysregulated immune responses [1-5]. Moreover, several of these biomarkers are now transitioning into routine clinical use, with many others likely to follow in the near future [6].

It is well known that certain clinical laboratory tests are susceptible to both temperature and time-to-assay, with “routine” clinical tests such as lactate and ammonia demonstrating substantial susceptibility to handling conditions [7,8]. Given the heterogeneity of staff experience and infrastructure across both research and clinical settings, there is significant potential for variability in blood-processing conditions to affect the subsequent reliability of laboratory results, and therefore understanding the stability of individual proteins is imperative for appropriate workflow design and interpretation of results. Few studies have explored the impact of pre-processing protocols on neurological and inflammatory proteins, with those that have analysing only a small number of proteins [9–14].

In this prospective, within-participant pre-analytical stability study, we aimed to determine the effect of delayed centrifugation and temperature conditions on the abundance of a broad selection of plasma proteins measured using the NULISAseq CNS Disease Panel 120 (**FIG. 1A**), and to identify proteins that are robust or sensitive to realistic deviations from optimal processing.

## Materials and Methods

### Recruitment and Ethics

Patients admitted with traumatic brain injury (TBI) were recruited through the Neurosciences Critical Care Unit, Addenbrooke’s Hospital, Cambridge, UK. Assent was gained via legal consultee advice (Cambridgeshire 2 Research Ethics Committee; LREC 97/290). As the focus of this study was technical, the timing of blood draw in relation to injury was not pre-specified.

### Blood Processing

Whole blood was drawn from the indwelling arterial catheters sited as part of routine clinical care. Six EDTA tubes were drawn at the same time, and then processed according to the following protocols (**FIG. 1B**):

*Protocol 1:* EDTA tube placed on ice immediately after drawing, centrifuged 15 minutes after blood draw, plasma component aspirated, and immediately cryopreserved.

*Protocol 2:* EDTA tube kept at room temperature after drawing, centrifuged 15 minutes after blood draw, plasma component aspirated, and immediately cryopreserved.

*Protocol 3:* EDTA tube placed on ice immediately after drawing, centrifuged 60 minutes after blood draw, plasma component aspirated, and immediately cryopreserved.

*Protocol 4:* EDTA tube kept at room temperature after drawing, centrifuged 60 minutes after blood draw, plasma component aspirated, and immediately cryopreserved.

*Protocol 5:* EDTA tube kept at room temperature after drawing, centrifuged 6 hours after blood draw, plasma component aspirated, and immediately cryopreserved.

*Protocol 6:* EDTA tube kept at room temperature after drawing, centrifuged 24 hours after blood draw, plasma component aspirated, and immediately cryopreserved.

All samples were centrifuged at 1500 × g for 10 minutes, the plasma component aspirated, and cryopreserved at −70 °C. The samples were collected over three months; once all samples were collected, they were thawed and batch processed on the NULISAseq CNS Disease Panel 120.

### Alamar Biosciences NULISAseq

Samples were thawed, 50 µL aliquoted into a 96 well plate, and then assayed in singlicate on the Argo HT instrument using the NULISAseq CNS Disease Panel 120 (Alamar Biosciences), as per the manufacturer’s instructions. The NULISAseq CNS Disease Panel 120 quantifies the relative abundance of 131 proteins (**FIG. 1A**). Library sequencing was performed using the NextSeq 2000 Sequencing System (Illumina, Inc., San Diego, CA, USA) using the custom recipe provided by Alamar Biosciences.

### Statistics

NULISA assays generate an NPQ value, which is a Log2 transformed value of the relative abundance of each protein compared to the concentrations of three internal control samples. A protein is considered “detectable” when the signal is at least 3 standard deviations above the mean signal of negative control wells. The data for APOE4 was included in ICC and %CV analyses but excluded from the median change analysis, as 7/13 participants had an NPQ of 0 at Protocol 1 (consistent with APOE ε4 non-carrier status; explained in Results), so within-participant ratios could not be calculated.

Two-way random effects, absolute agreement, single measures intraclass correlation coefficients (ICC) were calculated using the psych package in R, and coefficients of variation (%CV; = standard deviation / mean x 100) in Microsoft Excel. NPQ data were first anti-logged (so that interpretation of the resultant %CV and ICC against comparator assays where data is not automatically logged would be clearer), and then ICC and %CV were calculated for each protein across the six protocols per participant. The median of these %CVs was then calculated for each protein across all participants. ICC reliability was interpreted using the following thresholds: >0.9 = excellent, 0.75-0.9 good, 0.5-0.75 = moderate, <0.5 = poor [15]. These two techniques were used as complementary measures of assay reliability: %CV reports pure analytical precision independent from variability between individuals (what is the size of SD relative to the mean), whereas ICC assesses the impact of assay precision within the context of population (how much does variability within the assay compromise the ability to differentiate individuals i.e. an assay could have a high %CV, but if the interindividual variability is large, this may have little practical detrimental impact). %CV is our primary outcome of interest, as the interindividual variance required for the ICC may be poorly representative given the small sample size.

### LLM Usage

Claude (Anthropic) was used to assist with the formatting of this manuscript to the journal’s requirements, to highlight errors and inconsistencies in earlier drafts, and to develop the graphical abstract.

## Results

### Patient characteristics

Thirteen patients were recruited, and the demographics are shown in **Supplementary Table A**.

### Proteomic Quality Control Results

107/131 proteins were “detectable” (defined as a signal ≥3 standard deviations above the mean negative control signal) in all samples, and 22 proteins above the lower limit of detection in between 1-99% samples. Two proteins (SNAP25 and YWHAZ) were reported below the limit of detection in all samples. **FIG. 1C** demonstrates the distribution of detectability, with proteins below 100% highlighted in the inset. A measurable signal was obtained for all proteins in all samples (even if below the manufacturer’s definition of detectability), aside from APOE4 which aims to infer *APOE* ε4 status by quantifying apolipoprotein E4 protein isoform, such that a negative signal suggests an individual is a non-carrier, an intermediate signal suggests heterozygosity and a high signal suggests *APOE* ε4 homozygosity.

**Figure 1:**
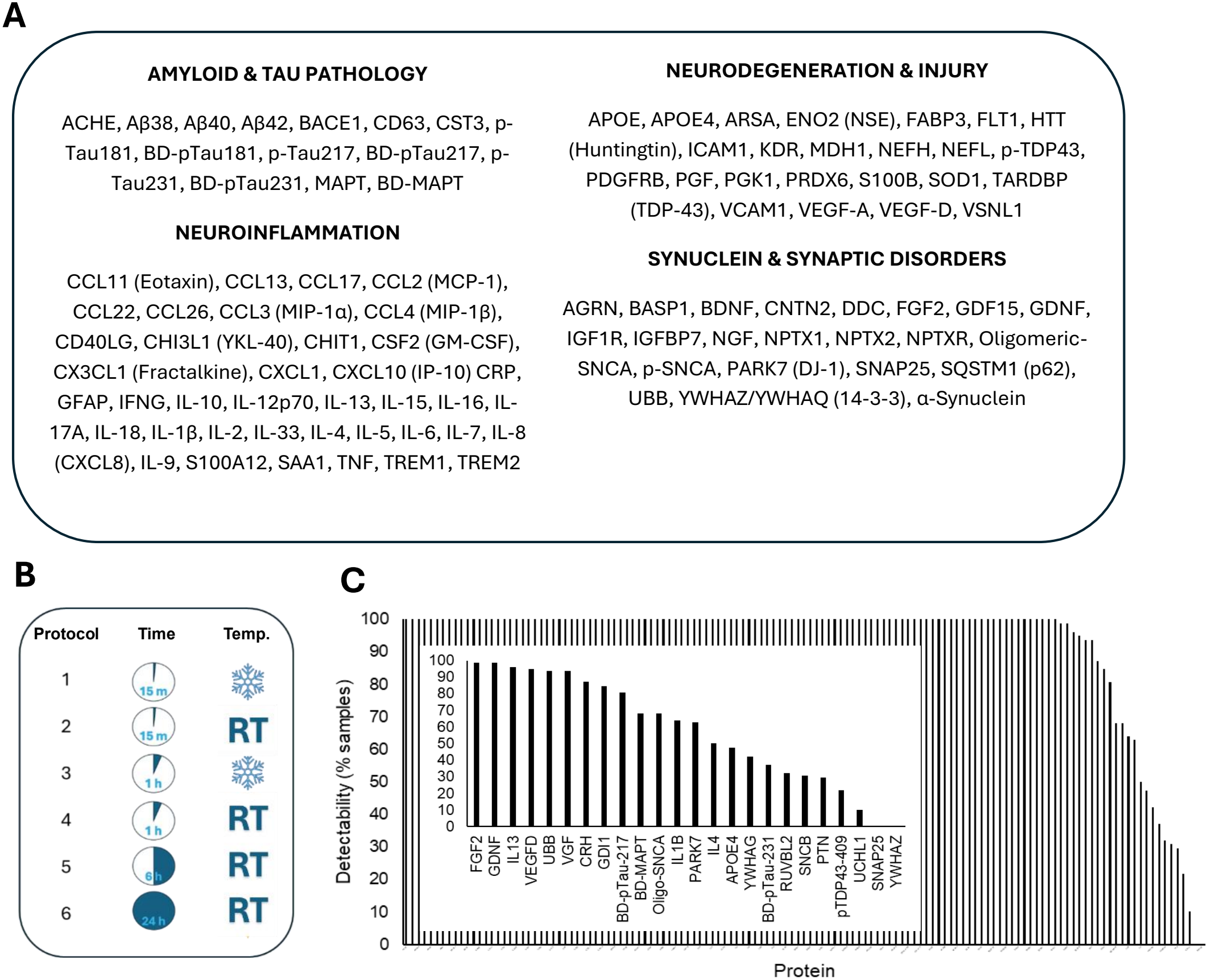
**A**) List of proteins quantified on the NULISAseq CNS Disease Panel 120; **B**) Diagram summarising processing conditions (RT = Room temperature); **C**) Distribution of detectability across proteins, with those <100% displayed in inset.

### Variability Across Pre-processing Conditions

The majority of proteins displayed good stability across all pre-processing conditions, with an ICC greater than 0.9 in 70/131 (53%) and %CV of less than 20% in 95/131 (73%). **FIG. 2A&B** demonstrate the distribution of proteins by ICC and %CV, and FIG. 2C the 20 best and worst performing proteins by %CV. All data, including percentage change against the reference standard (Protocol 1) are tabulated in **Supplementary Tables B and C**, and graphed in **Supplementary FIG. A**. Detectability status did not systematically influence the reproducibility (FIG. 2D), although the low %CV of proteins with poor detectability (e.g. SNAP25, YWHAZ) should be interpreted with caution given the risk of a floor-effect. Reassuringly, “workhorses” of biomarker research such as NfL, GFAP, IL-6 and IL-10 showed impressive reproducibility, with %CV between 5-10%.

**FIG. 2E** demonstrates representative plots of stability across processing conditions for 3 well-performing and 3 poorly-performing proteins. In each of the three poorly-performing proteins, there was a clear effect of time to centrifugation and cryopreservation, and the suggestion that storage on ice at least up to one hour was protective against this effect in some proteins. To quantify the effect of each individual protocol, we calculated the median change in abundance relative to Protocol 1 (Excluding APOE4; Supplementary Table C). After one hour on ice, 123/130 proteins remained within 20% of their reference value; however, this fell to 115/130 after one hour at room temperature, 101/130 at 6 hours and 81/130 at 24 hours, with the largest changes seen in BDNF, ANXA5, CD40LG, S100A12 and IL-1β (all >20-fold at 24 hours).

**Figure 2:**
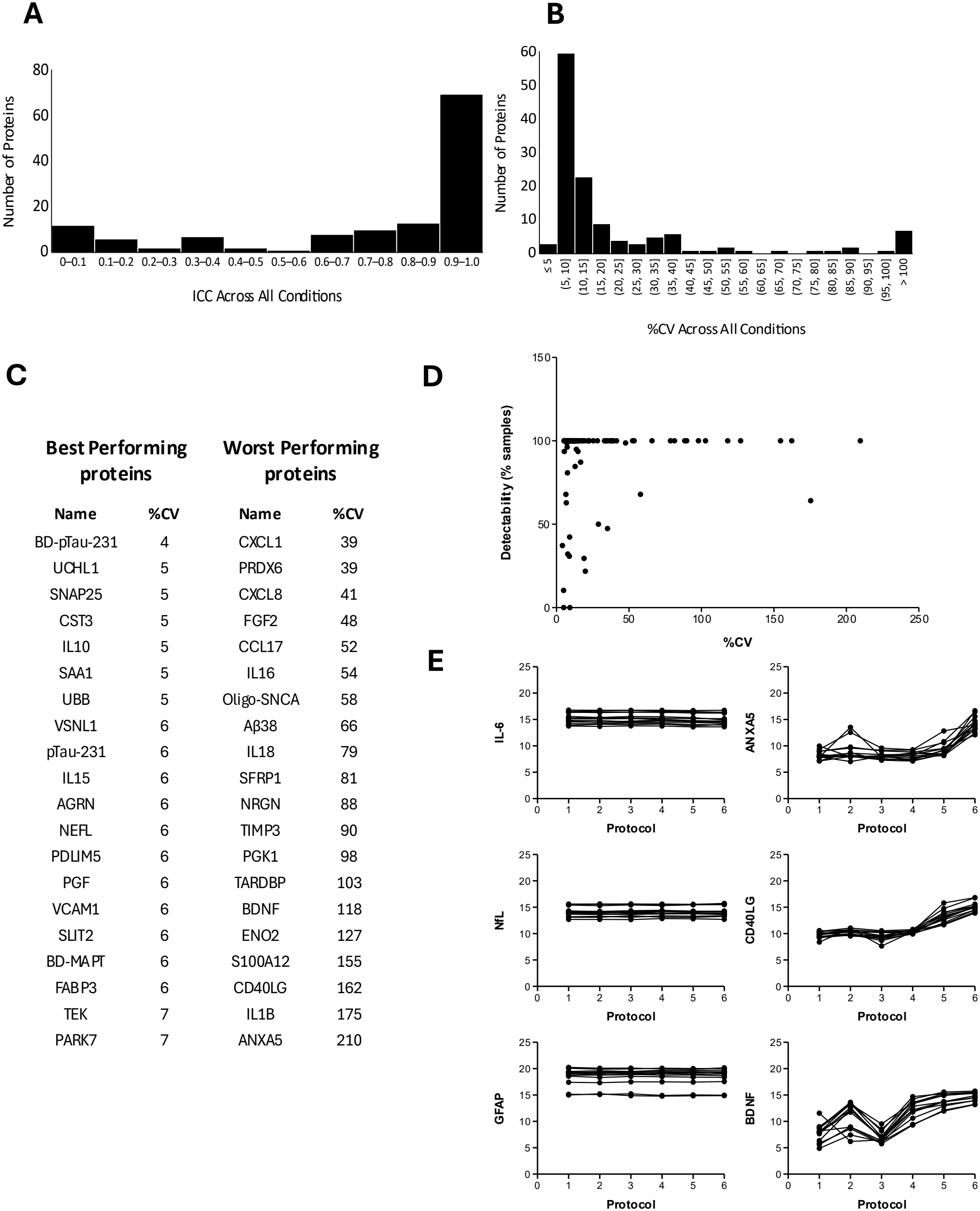
Distribution of ICC (**A**) and %CV (**B**) across all proteins. List of 20 “best” and “worst” performing proteins by %CV (**C**). Detectability of protein does not significantly affect %CV (**D**). Example data from 3 well- and 3 poorly-performing proteins (**E**)

Lastly, we explored whether the rank order of samples remained static despite the change in overall signal, with the rationale that perhaps all protocols were acceptable as long as all samples in a given study were processed identically, but we saw marked alterations in rank order in the worst performing proteins (**Supplementary FIG. B**).

## Discussion

In this study, we explored how plasma pre-processing conditions affected a broad selection of proteins commonly used in clinical research, some of which are becoming embedded in clinical care. We demonstrated that a significant proportion of proteins tested showed remarkable stability across pre-processing conditions, supporting their reliability even in settings where infrastructure does not allow for optimal processing conditions. However, a significant subset of proteins did show susceptibility to alterations in temperature and / or time to centrifugation and cryopreservation, and where optimal processing conditions have not been followed, the data pertaining to these proteins should be interpreted with caution.

Our data suggest that most proteins demonstrated minimal changes following one hour of storage prior to centrifugation and cryopreservation, particularly when maintained on ice, giving reassurance for reliability in studies where blood is processed on-site. These findings are similar to those demonstrated in more targeted panels of neurological biomarkers [12–13], where storage at 2–8 °C for up to 24 hours before centrifugation and freezing appeared to preserve concentrations. However, study designs where whole blood is couriered to a separate processing laboratory are likely to engender error into the subsequent results of the less-stable proteins.

A principal limitation of our study is the comparatively few pre-processing conditions studied. Ideally, we would have included additional experiments exploring whether the least stable proteins performed better if stored on ice at the 6 and 24 hour timepoints, as well as extending the time-window out to e.g. 72 hours and 1 week. Similarly, the study is based on samples from a comparatively small cohort and therefore conclusions about the specific effects of the various pre-processing conditions on the “unstable” proteins are limited. Furthermore, all participants were male, and all critically ill with TBI, which limits generalisability.

In summary, we have demonstrated that the majority of quantified plasma proteins remained remarkably stable despite prolonged storage at room temperature prior to centrifugation and cryopreservation, but that a minority are significantly affected by pre-processing conditions.

## Data availability statement

All data are available via the corresponding author on reasonable request

## Acknowledgements

We thank the participants and their families for supporting this research, and the broader TBI-REPORTER team.

## References

1. Barro C, Zetterberg H. The blood biomarkers puzzle – a review of protein biomarkers in neurodegenerative diseases. J Neurosci Methods. 2021;361:109281.

2. Williams SA, Kivimaki M, Langenberg C, Hingorani AD, Casas JP, Bouchard C, et al. Plasma protein patterns as comprehensive indicators of health. Nat Med. 2019;25(12):1851–7.

3. Mondello S, Amrein K, Czeiter E, Citerio G, Diaz-Arrastia R, Gao G, et al. Prognostic value of blood-based protein biomarkers in traumatic brain injury: a living systematic review and meta-analysis. J Neurotrauma. 2025;42(15–16):1256–86.

4. Geyer PE, Kulak NA, Pichler G, Holdt LM, Teupser D, Mann M. Plasma proteome profiling to assess human health and disease. Cell Syst. 2016;2(3):185–95.

5. Cajander S, Kox M, Scicluna BP, Weigand MA, Almansa Mora R, Flohé SB, et al. Profiling the dysregulated immune response in sepsis: overcoming challenges to achieve the goal of precision medicine. Lancet Respir Med. 2024;12(4):305–22.

6. Teunissen CE, van Harten AC. Plasma biomarkers for Alzheimer disease: the road from laboratory results to clinical practice. Nat Rev Neurol. 2026;22(6):329–31.

7. Zavorsky GS, Gasparyan S, Stollenwerk NS, Brooks RA. Stability of whole blood lactate specimens at room temperature versus slushed ice conditions. Respir Care. 2021;66(3):494–500.

8. Hashim IA, Cuthbert JA. Elevated ammonia concentrations: potential for pre-analytical and analytical contributing factors. Clin Biochem. 2014;47(16–17):233–6.

9. Vincent FB, Nim HT, Lee JPW, Morand EF, Harris J. Effect of storage duration on cytokine stability in human serum and plasma. Cytokine. 2019;113:453–7.

10. Aziz N, Detels R, Quint JJ, Li Q, Gjertson D, Butch AW. Stability of cytokines, chemokines and soluble activation markers in unprocessed blood stored under different conditions. Cytokine. 2016;84:17–24.

11. Simpson S, Kaislasuo J, Guller S, Pal L. Thermal stability of cytokines: a review. Cytokine. 2020;125:154829.

12. Verberk IMW, Gouda M, Antwi-Berko D, van Leeuwenstijn M, Bongers B, Houtkamp IM, et al. Evidence-based standardized sample handling protocol for accurate blood-based Alzheimer’s disease biomarker measurement: results and consensus of the Global Biomarker Standardization Consortium. Alzheimers Dement. 2025;21(10):e70752.

13. Verberk IMW, Misdorp EO, Koelewijn J, Ball AJ, Blennow K, Dage JL, et al. Characterization of pre-analytical sample handling effects on a panel of Alzheimer’s disease–related blood-based biomarkers: results from the Standardization of Alzheimer’s Blood Biomarkers (SABB) working group. Alzheimers Dement. 2022;18(8):1484–97.

14. Ashton NJ, Suárez-Calvet M, Karikari TK, Lantero-Rodriguez J, Snellman A, Sauer M, et al. Effects of pre-analytical procedures on blood biomarkers for Alzheimer’s pathophysiology, glial activation, and neurodegeneration. Alzheimers Dement (Amst). 2021;13(1):e12168.

15. Koo TK, Li MY. A guideline of selecting and reporting intraclass correlation coefficients for reliability research. J Chiropr Med. 2016;15(2):155–63. Erratum in: J Chiropr Med. 2017;16(4):346.

