## Supplementary Figures and Tables for "Pre-analytical stability of 131 plasma neurological and inflammatory proteins measured by NULISA: Implications for Multi-Centre Clinical Studies and Clinical Care"

**Supplementary Data**:

**Supplementary Figure A:** Graphs of raw (anti-logged) data of all proteins

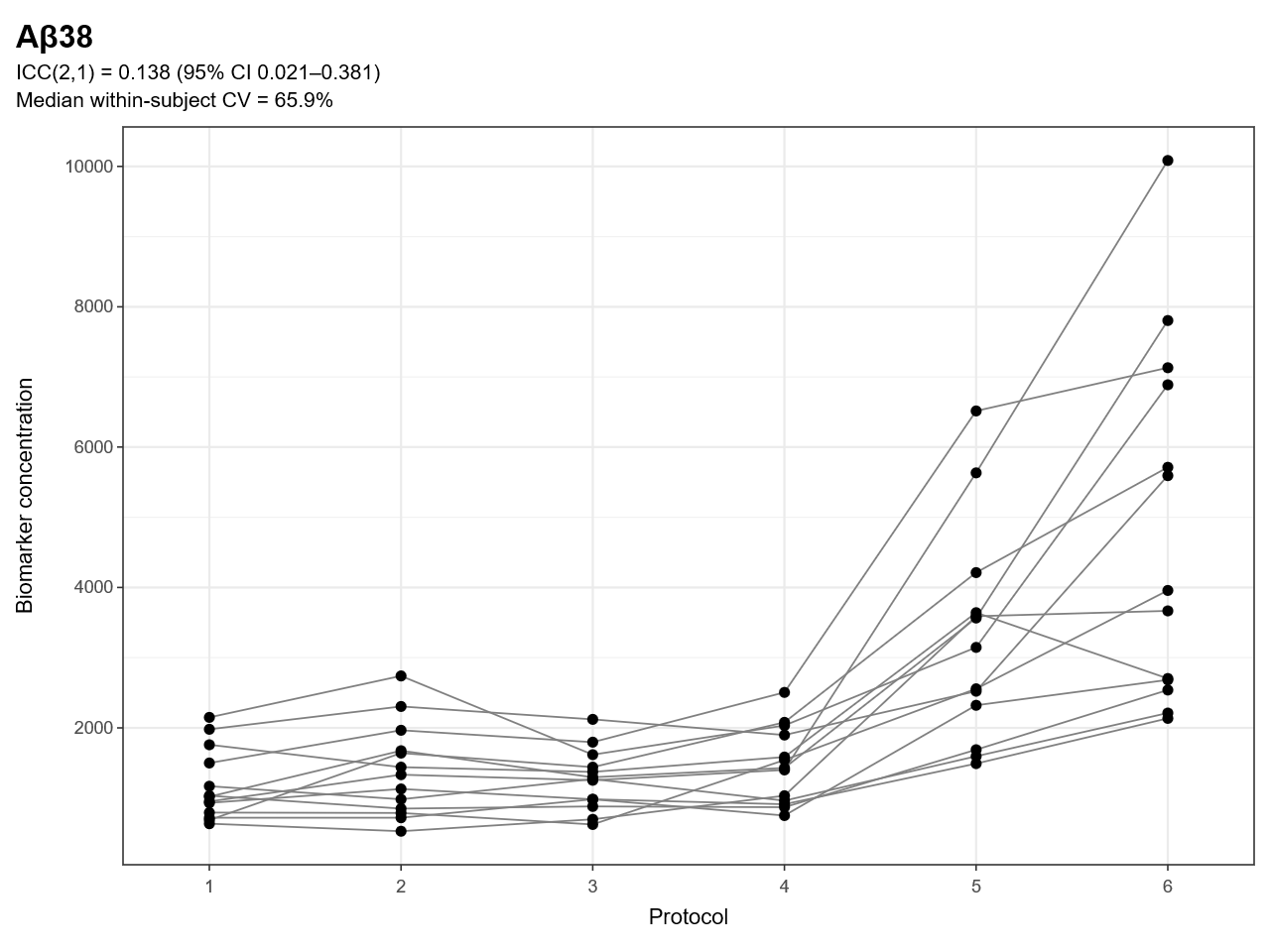

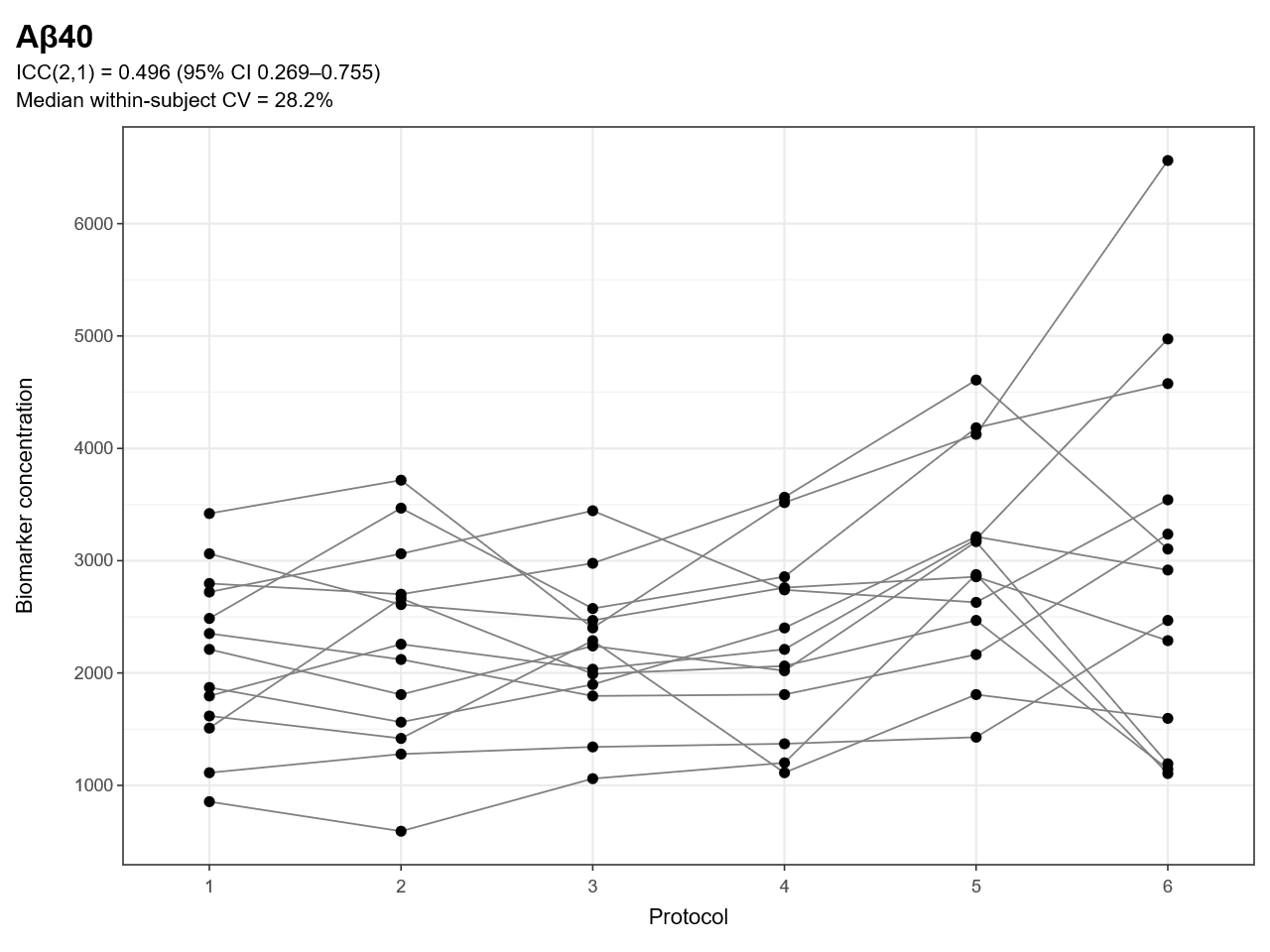

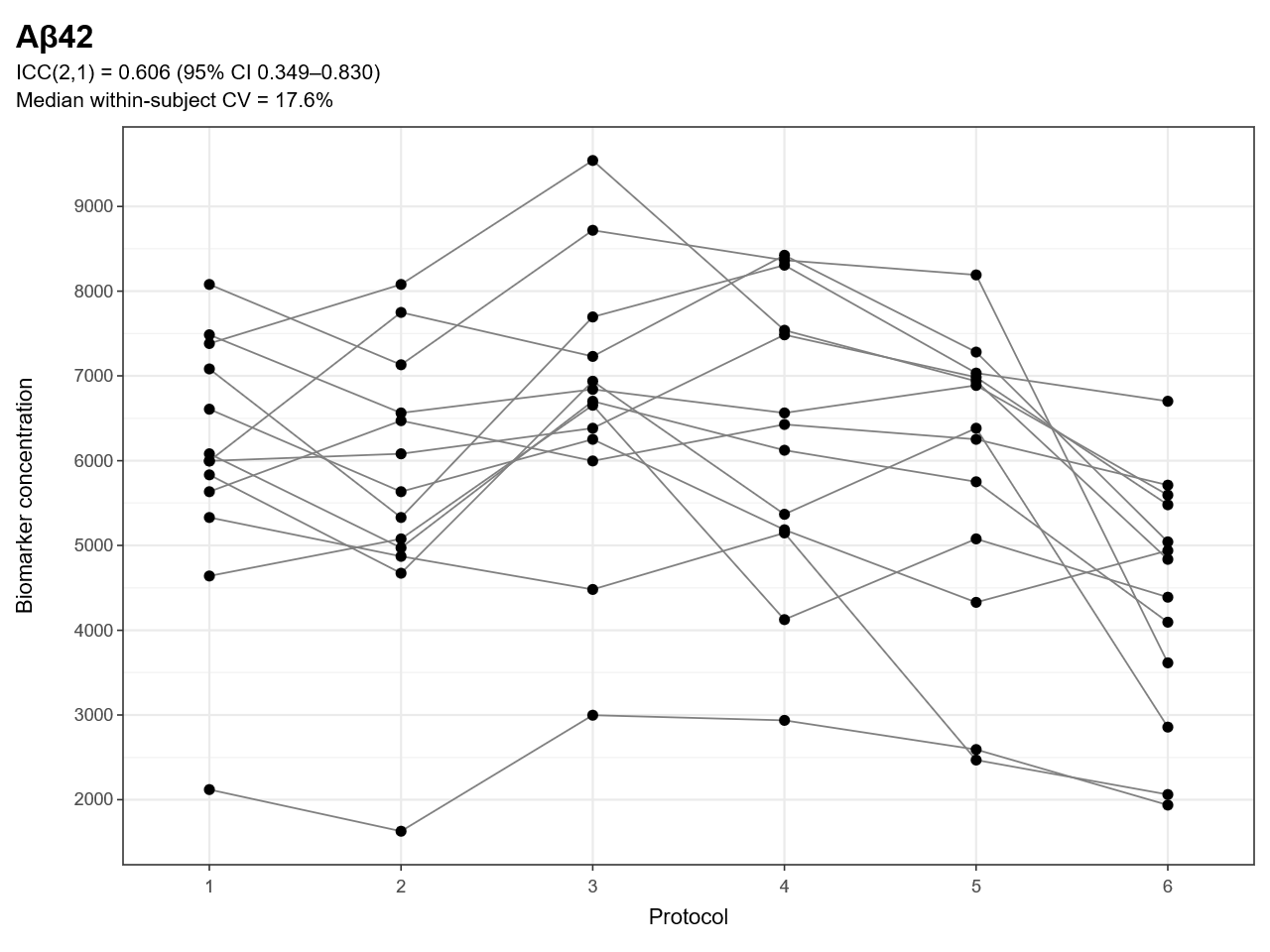

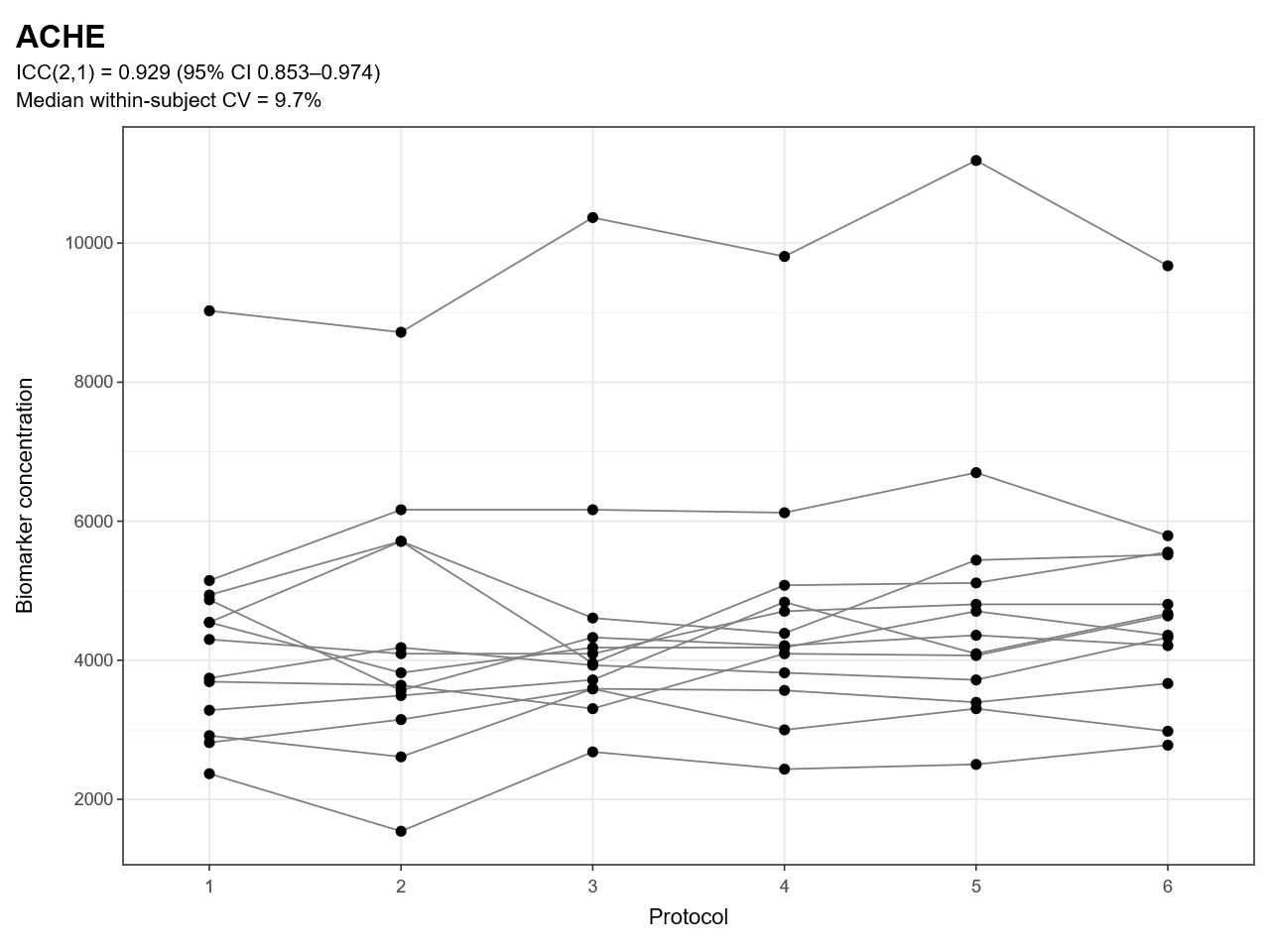

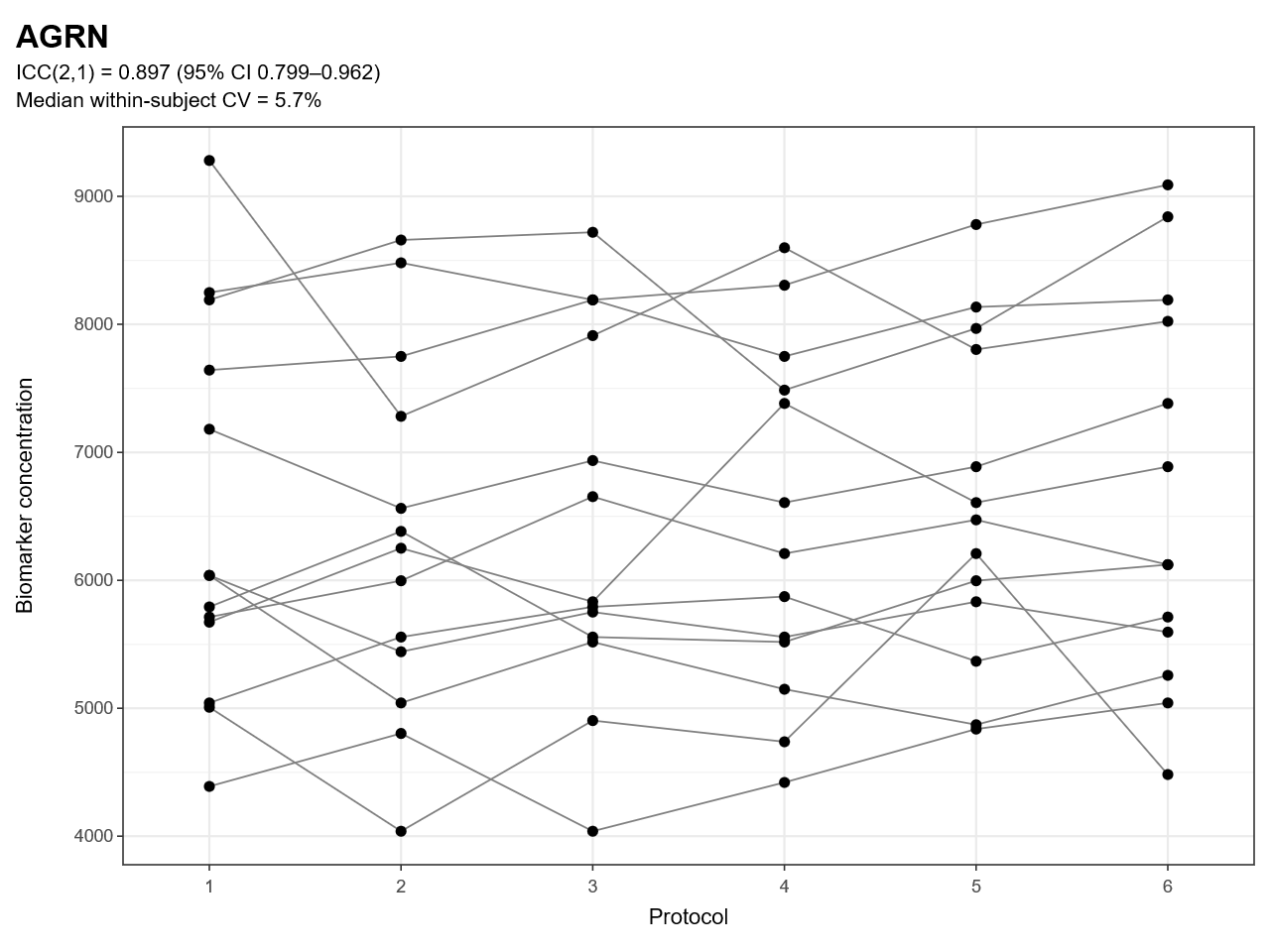

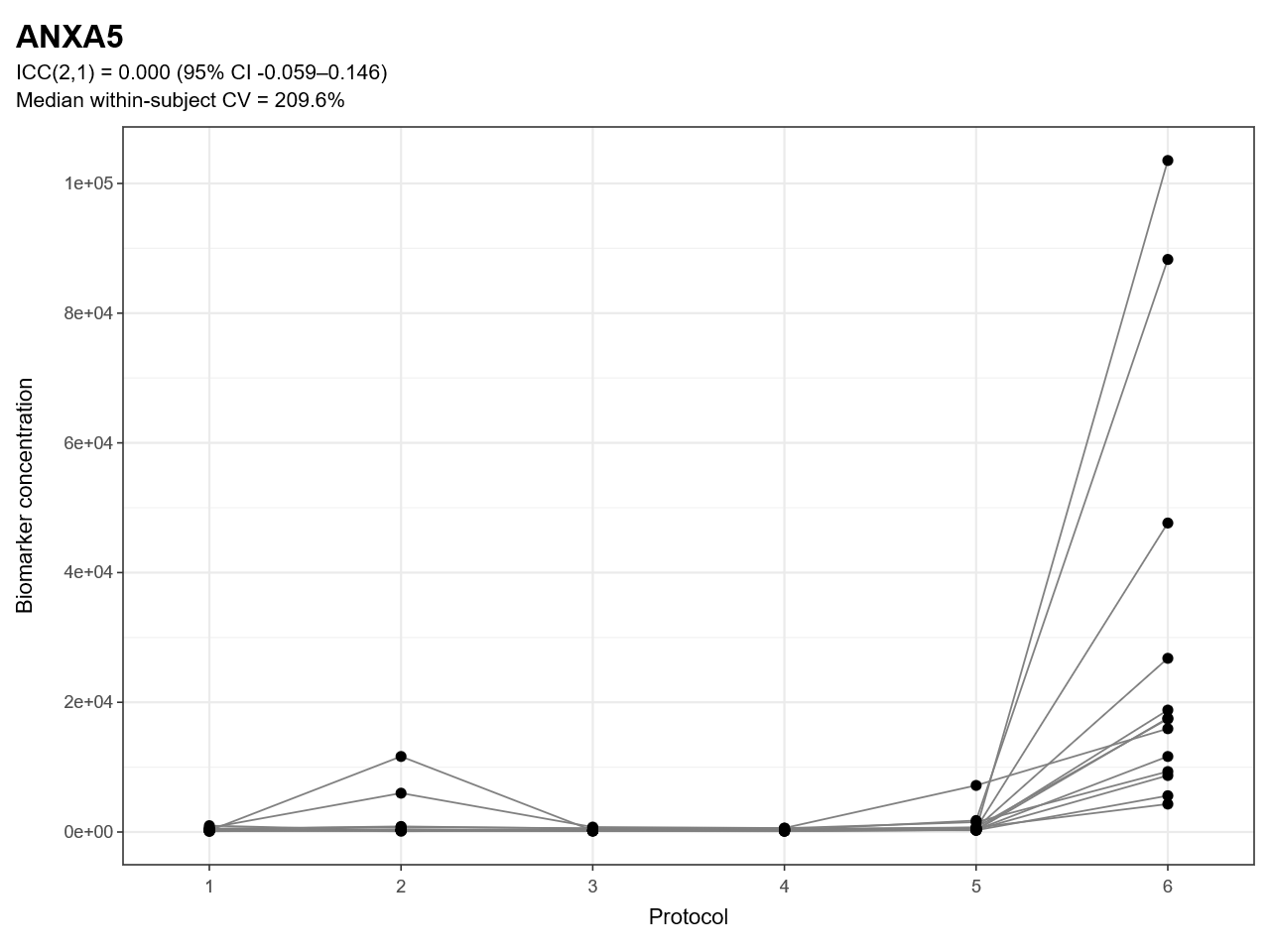

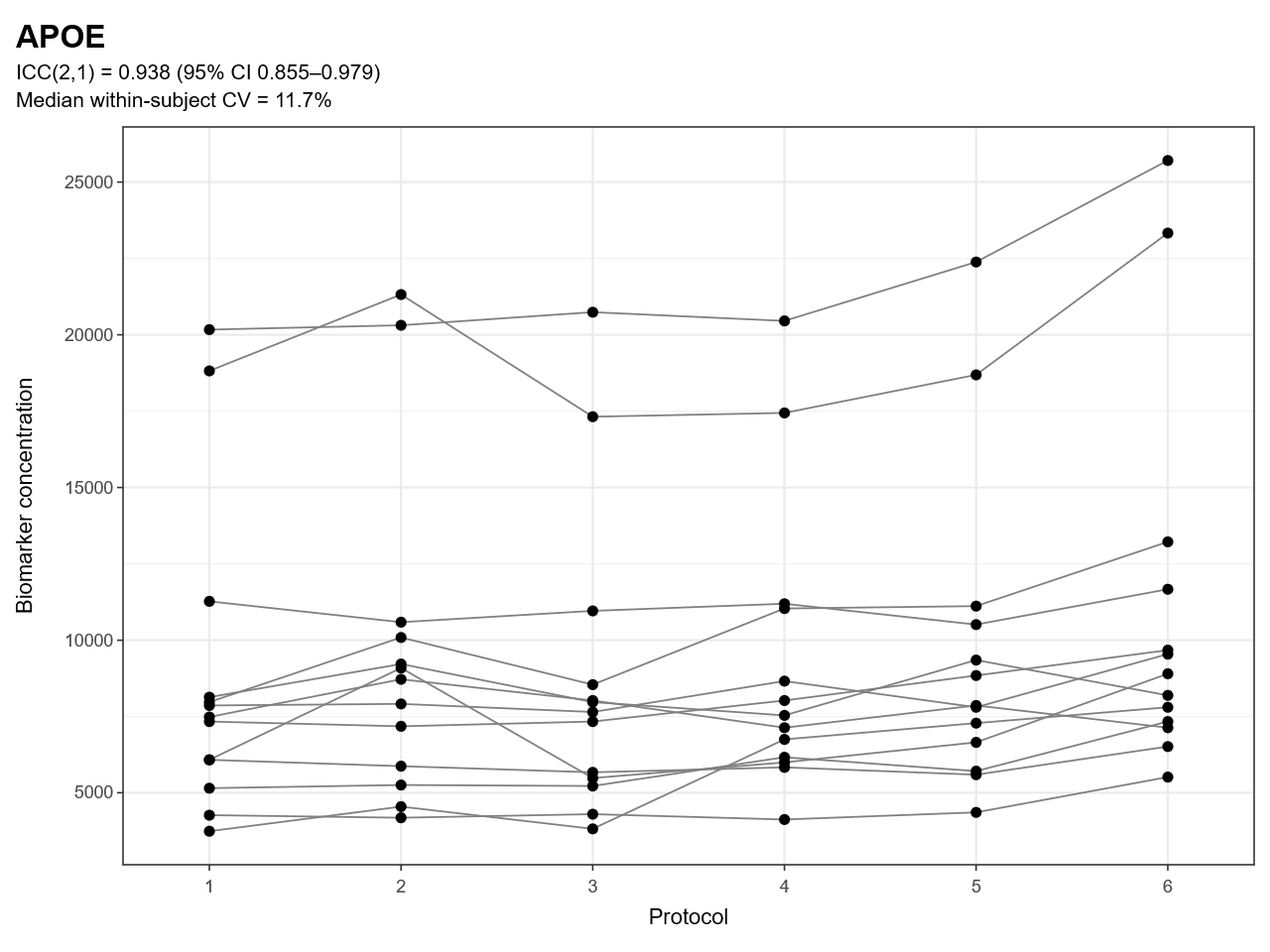

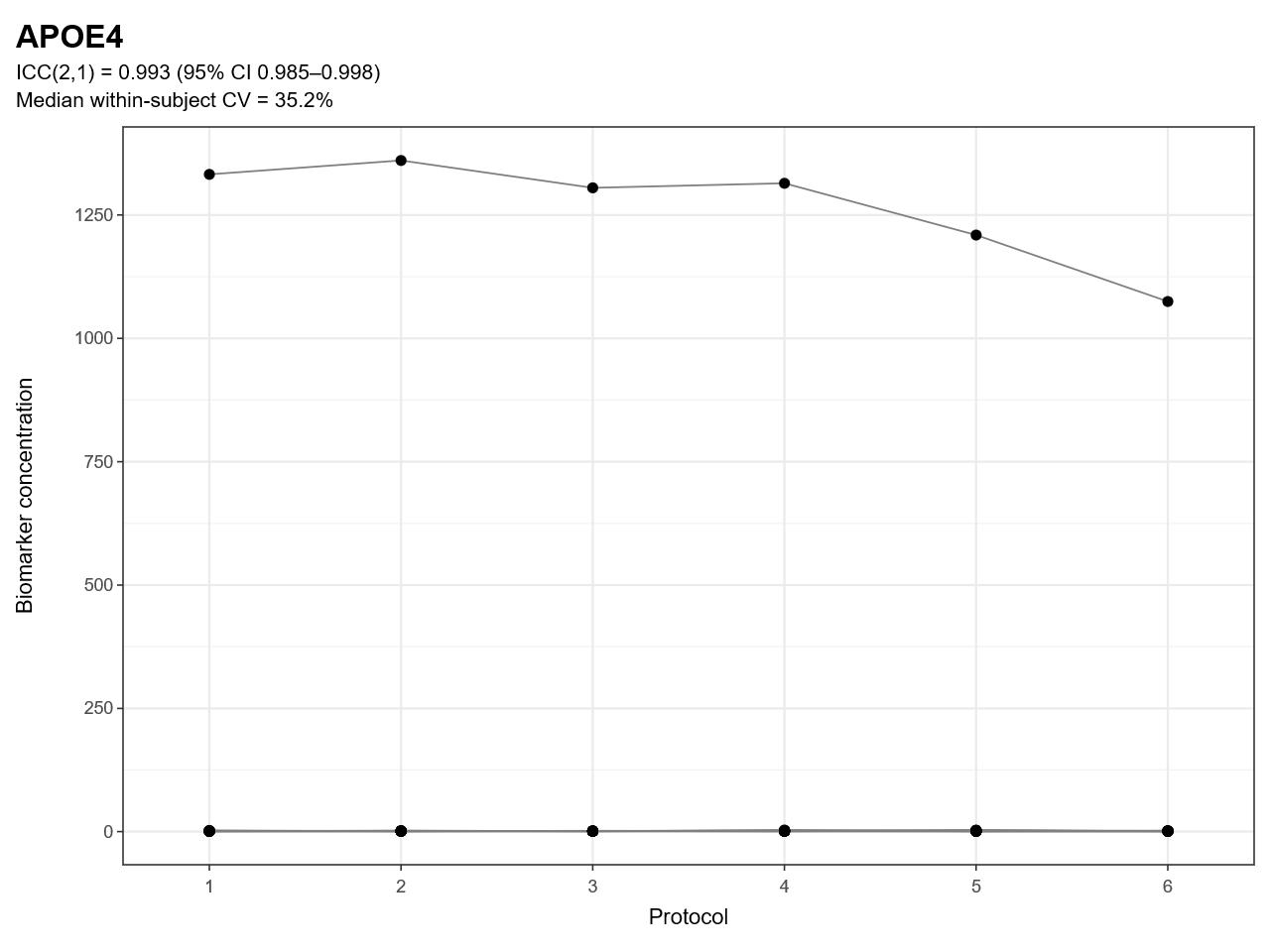

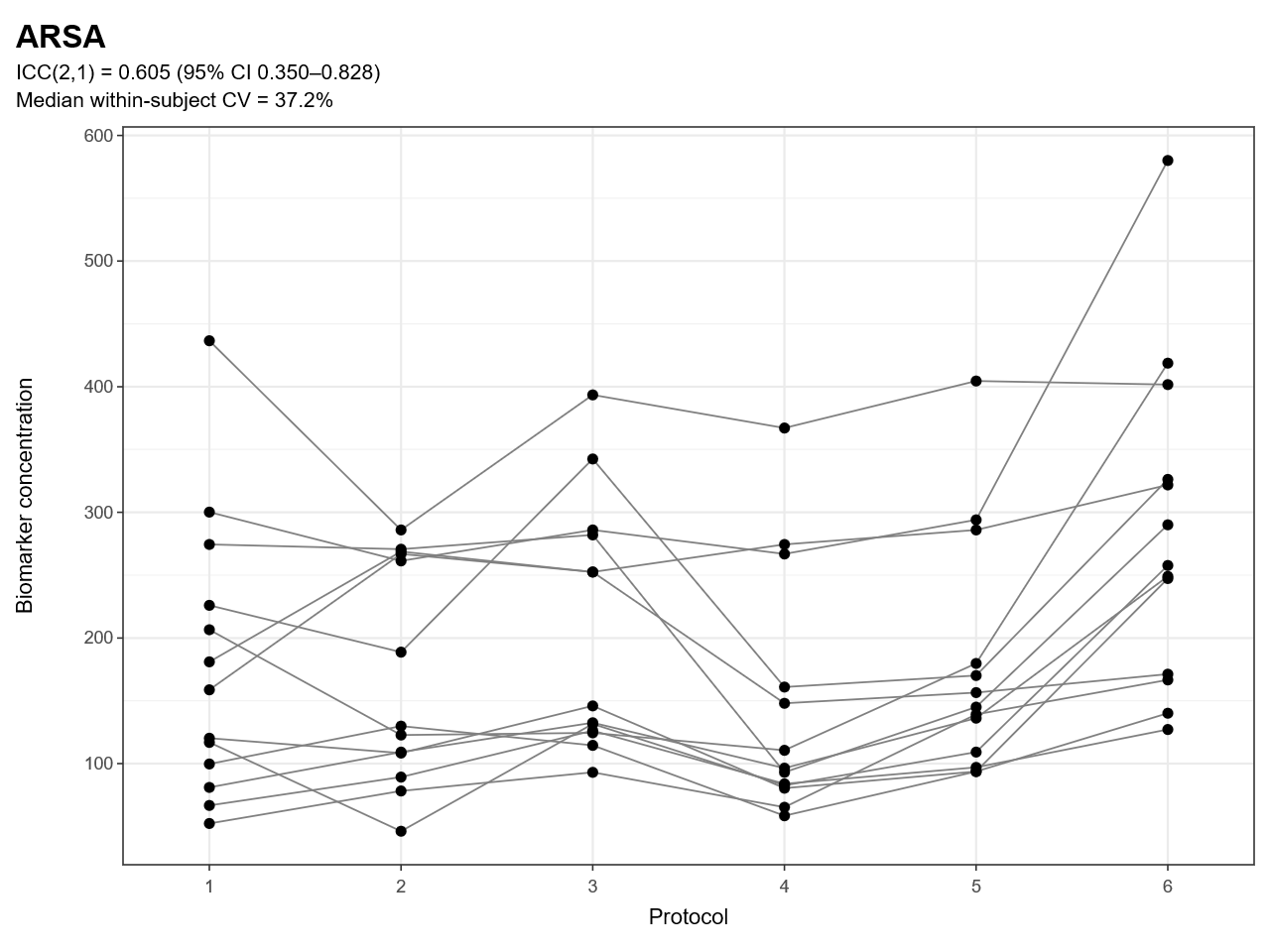

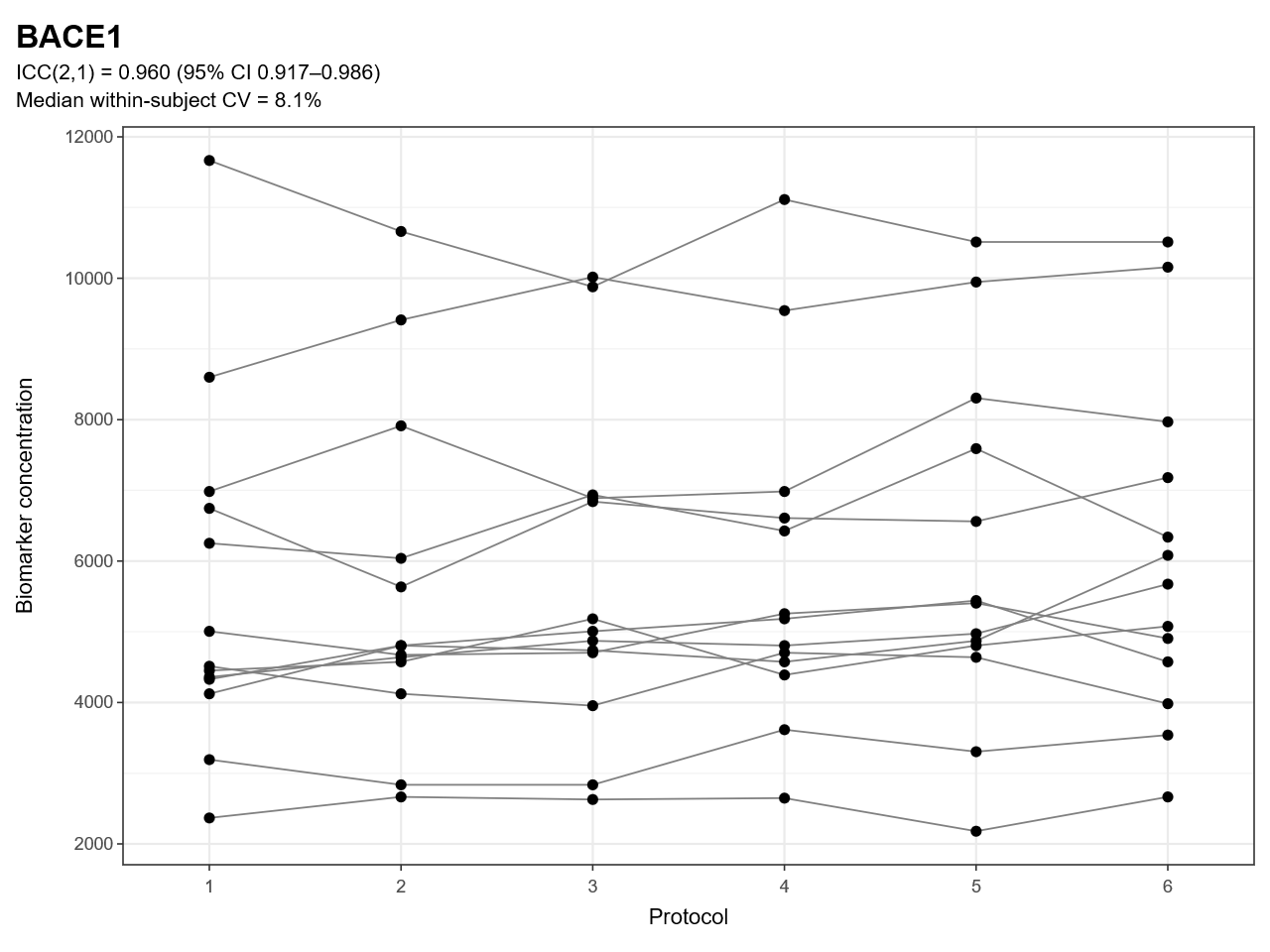

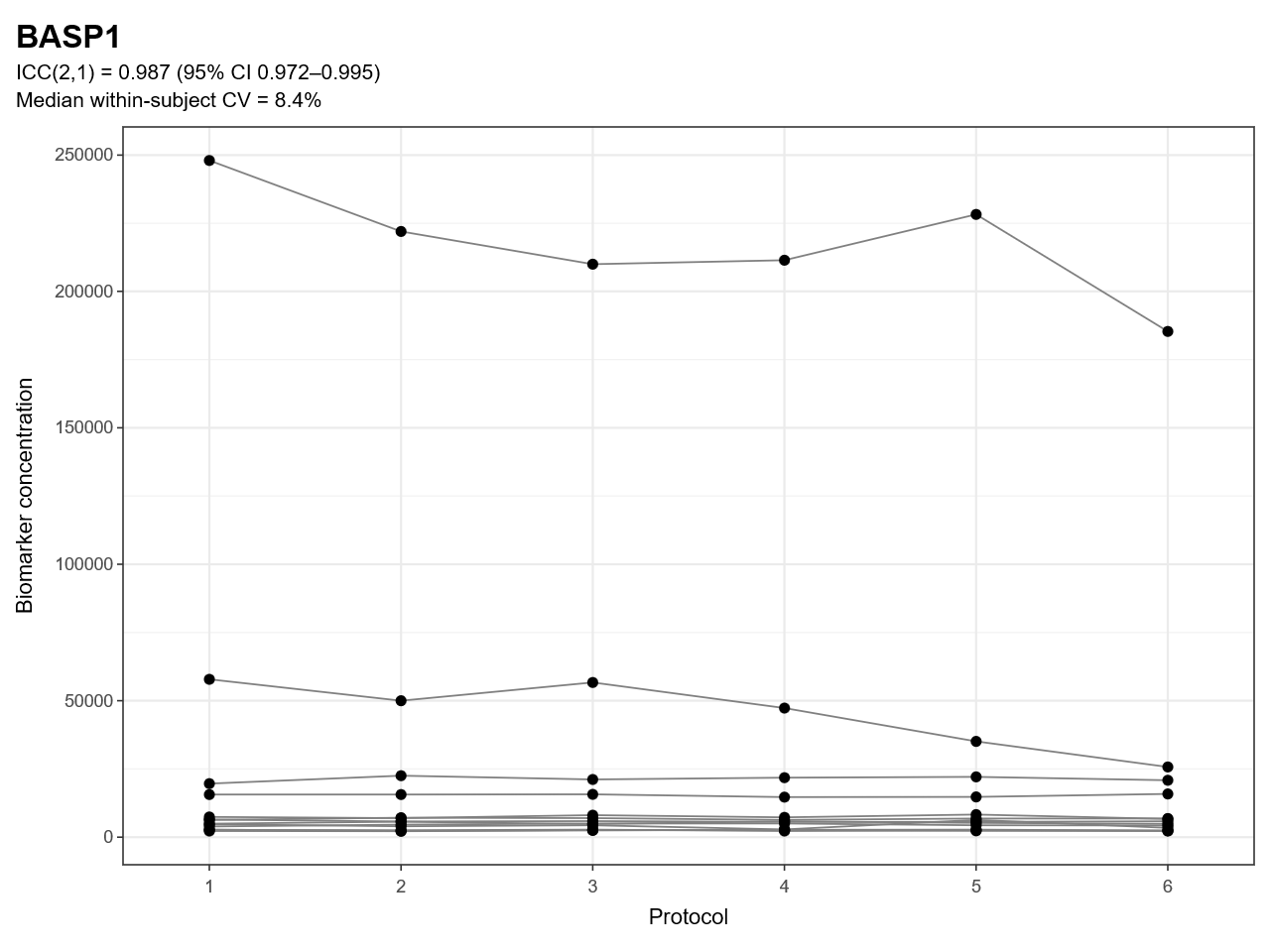

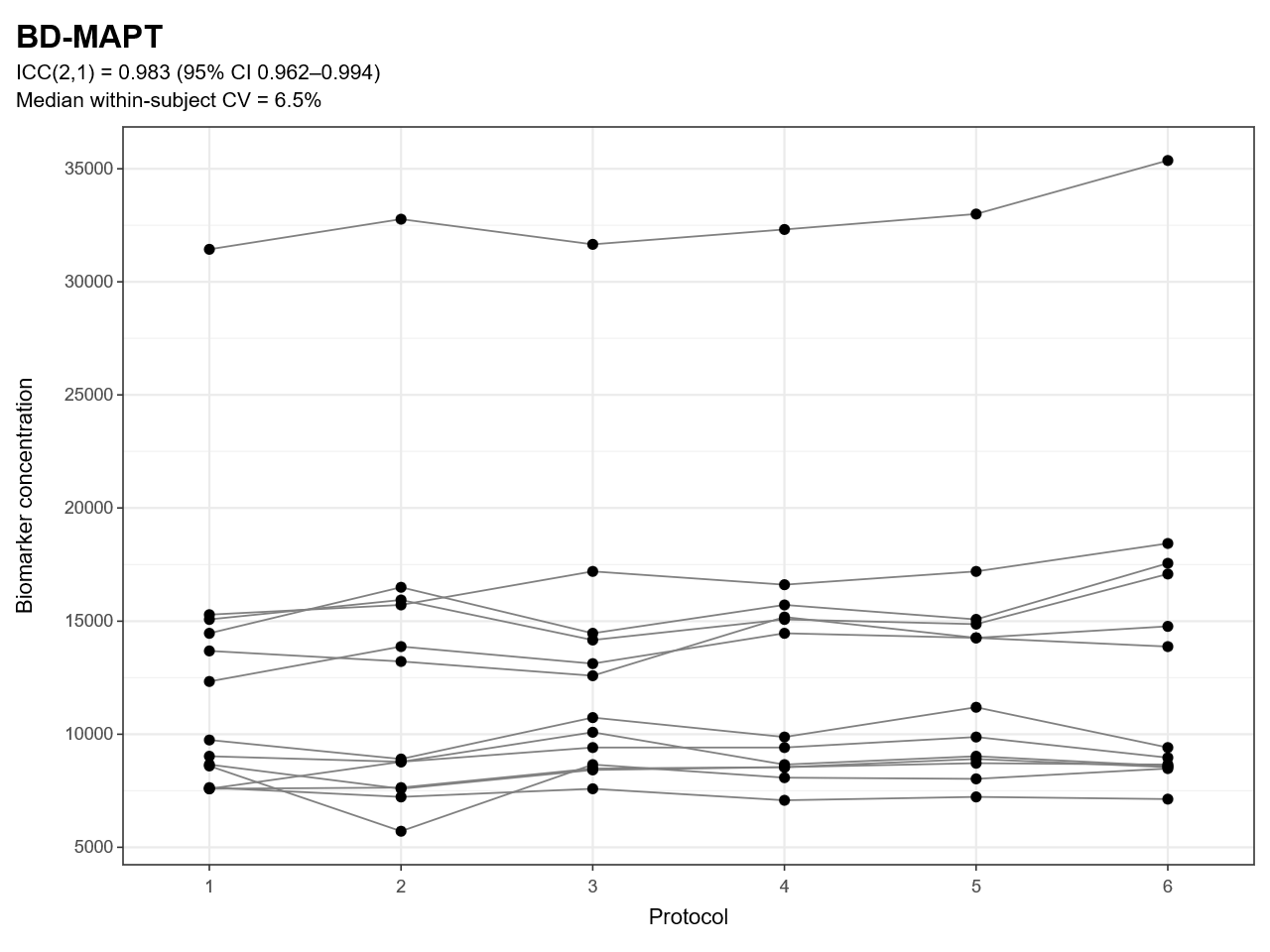

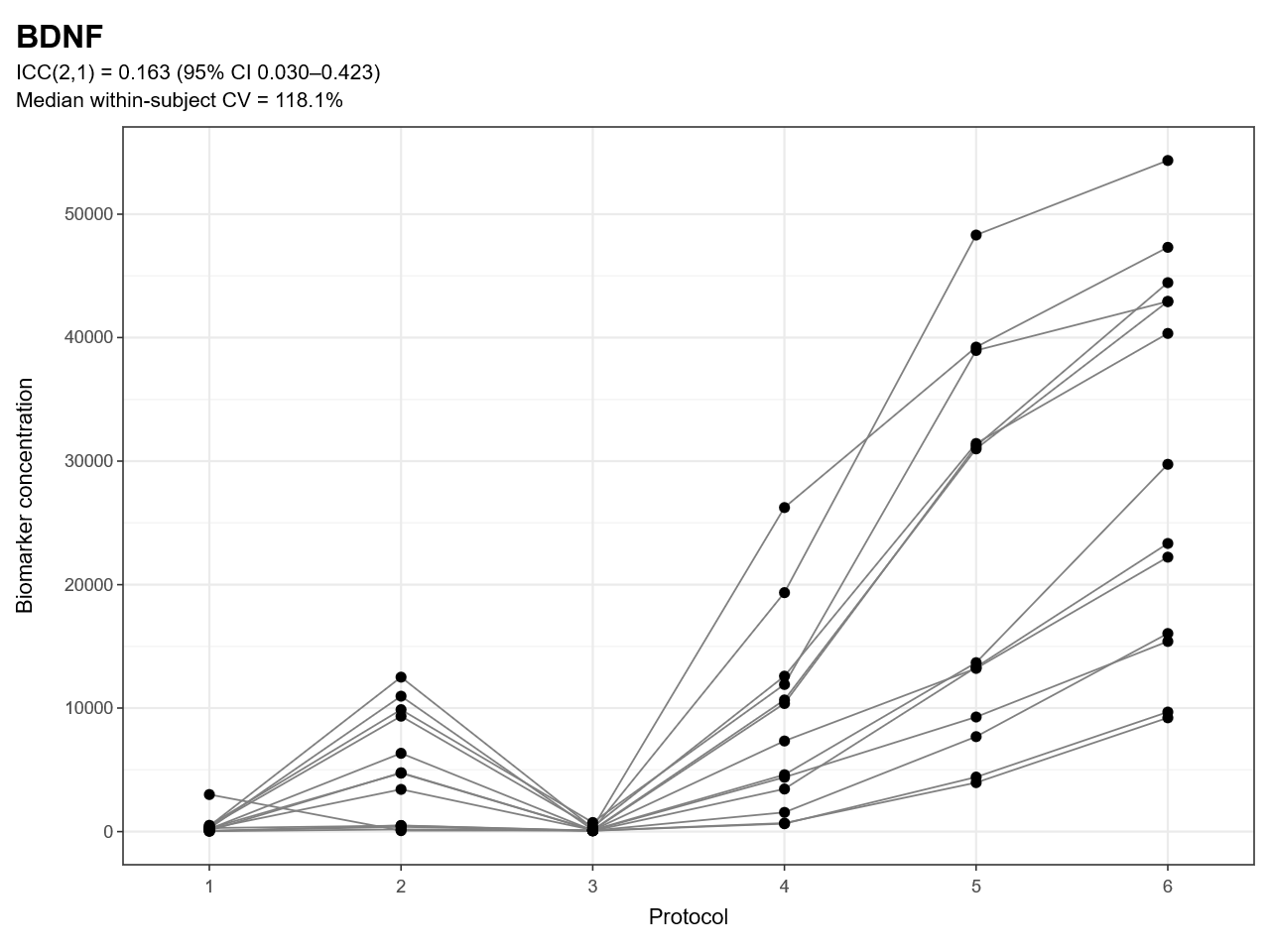

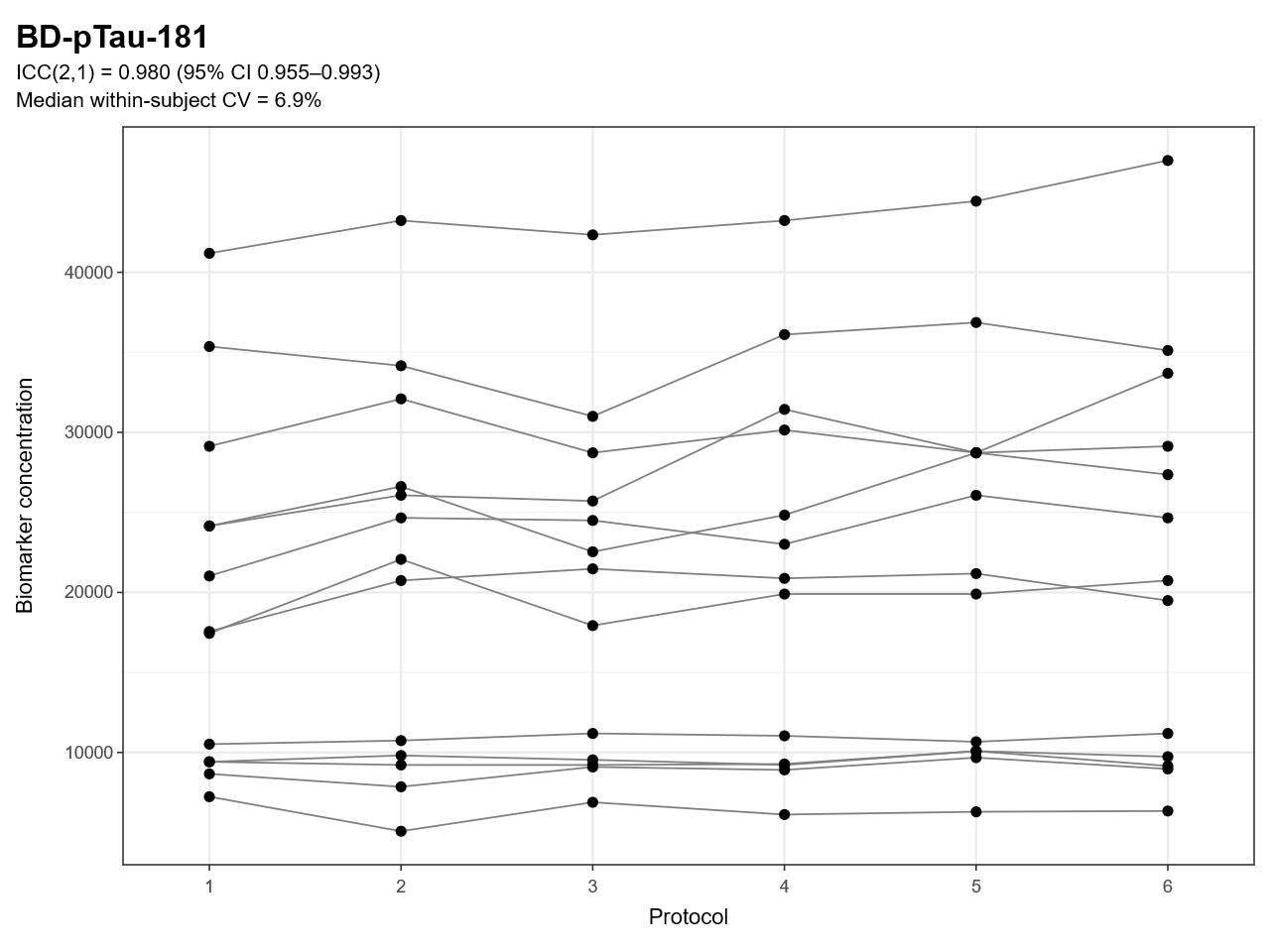

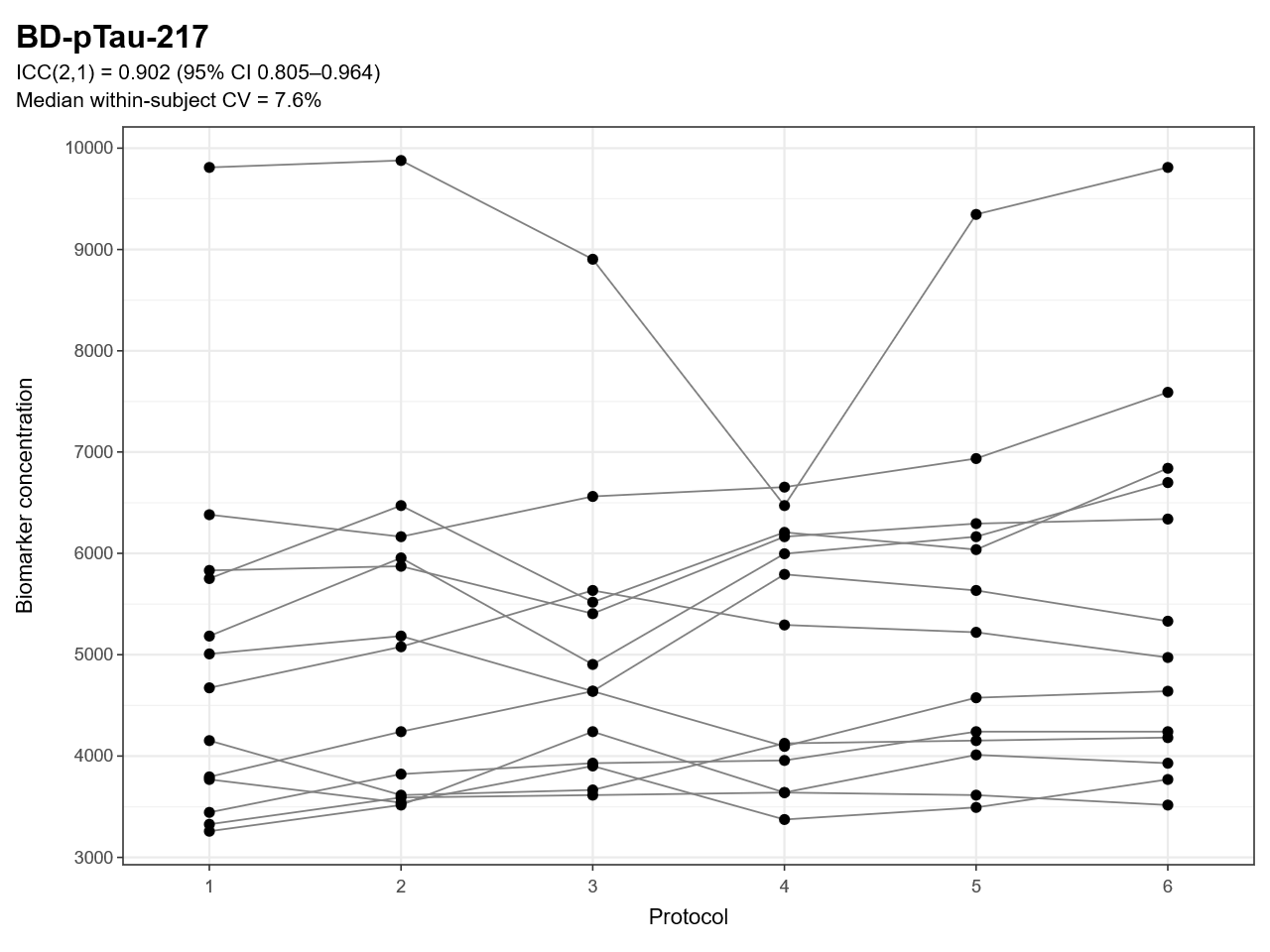

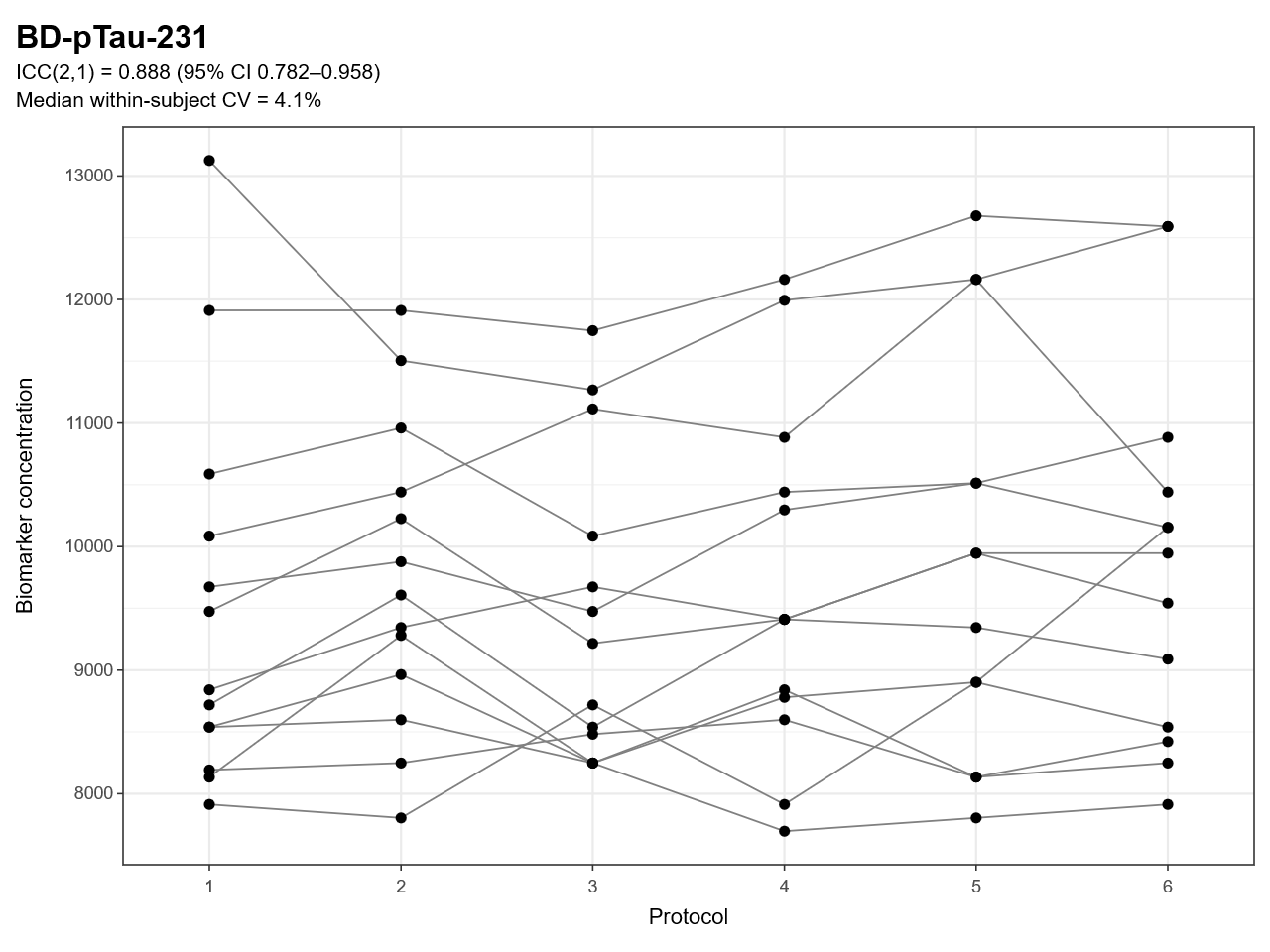

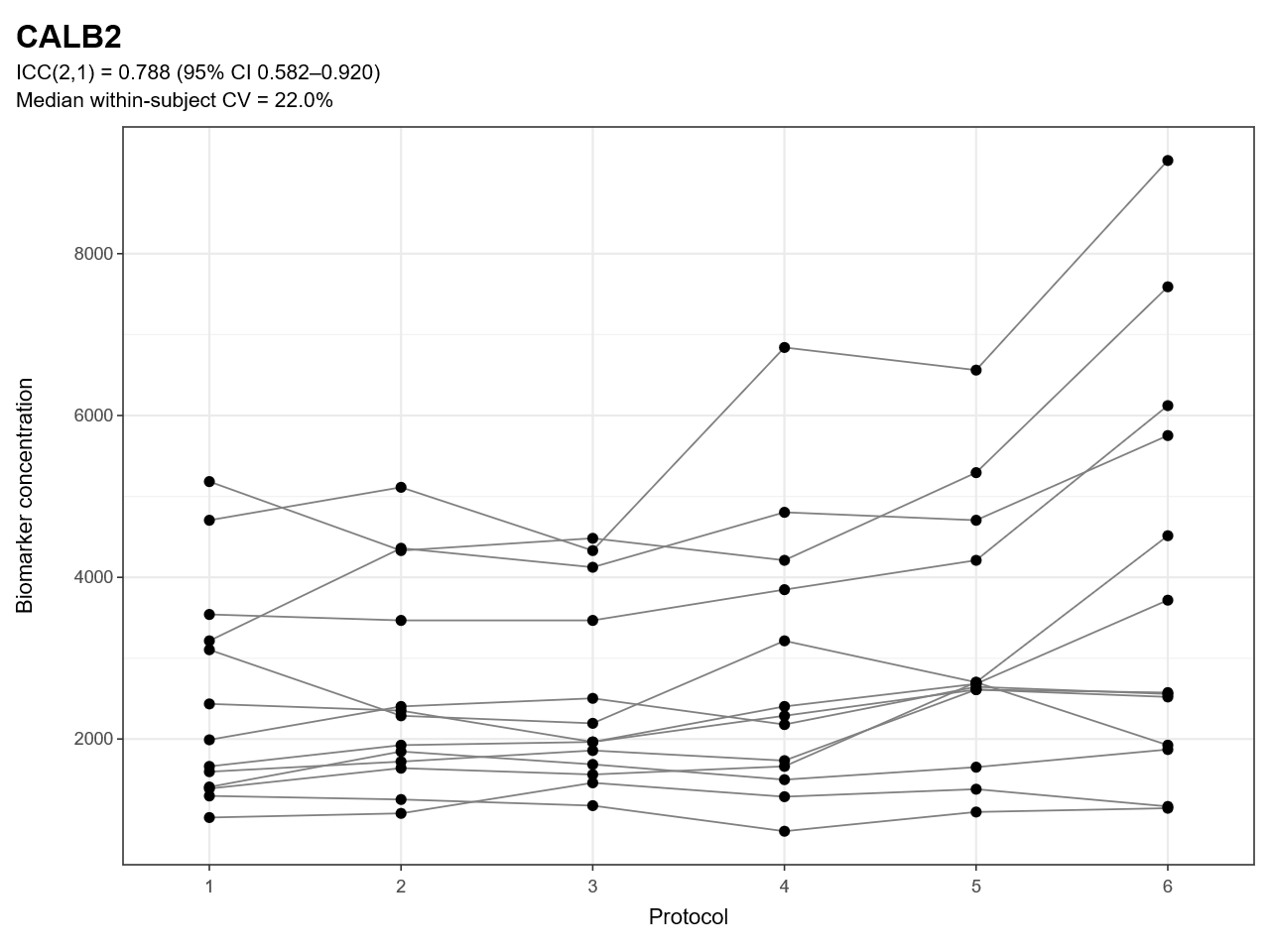

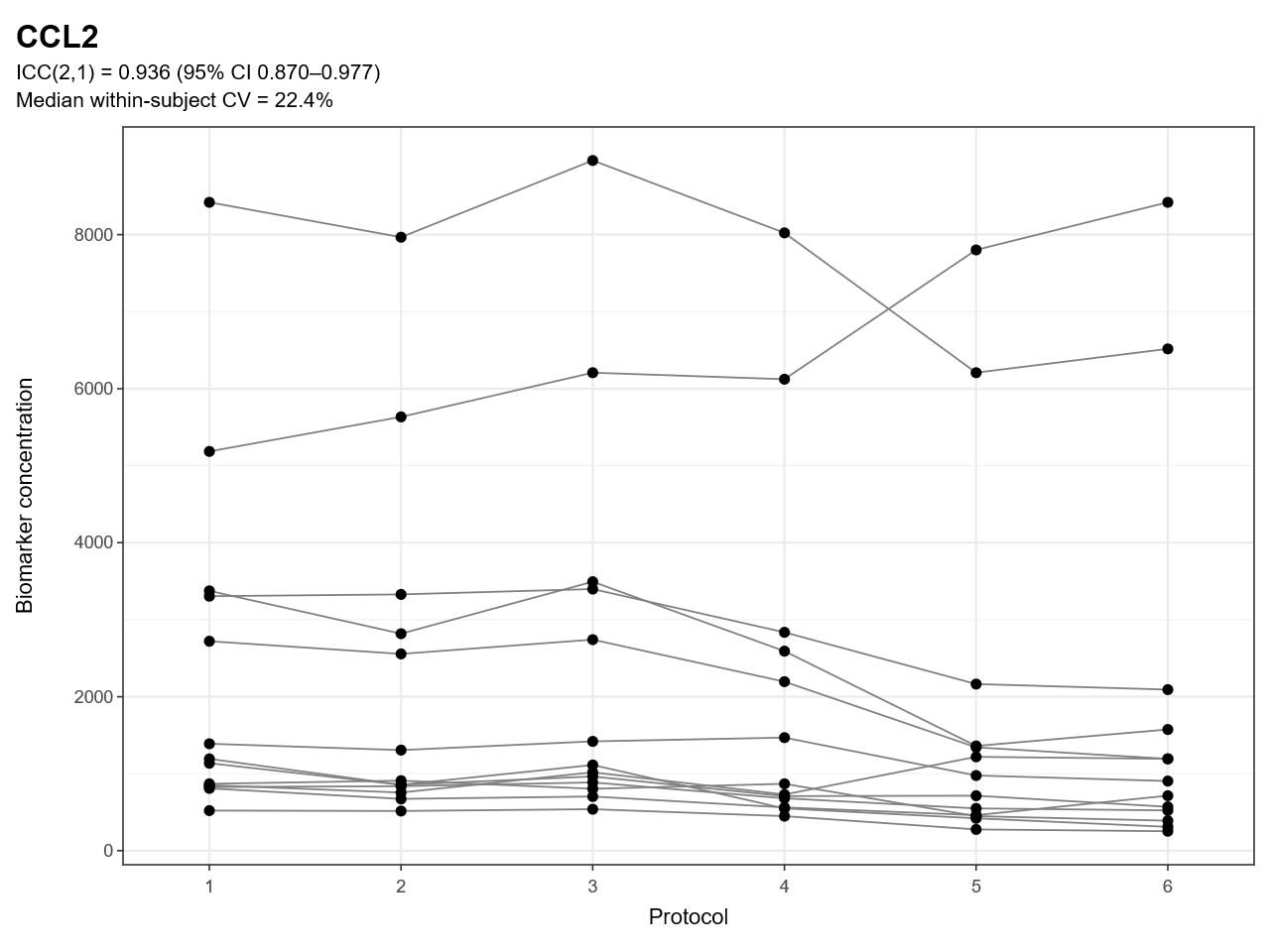

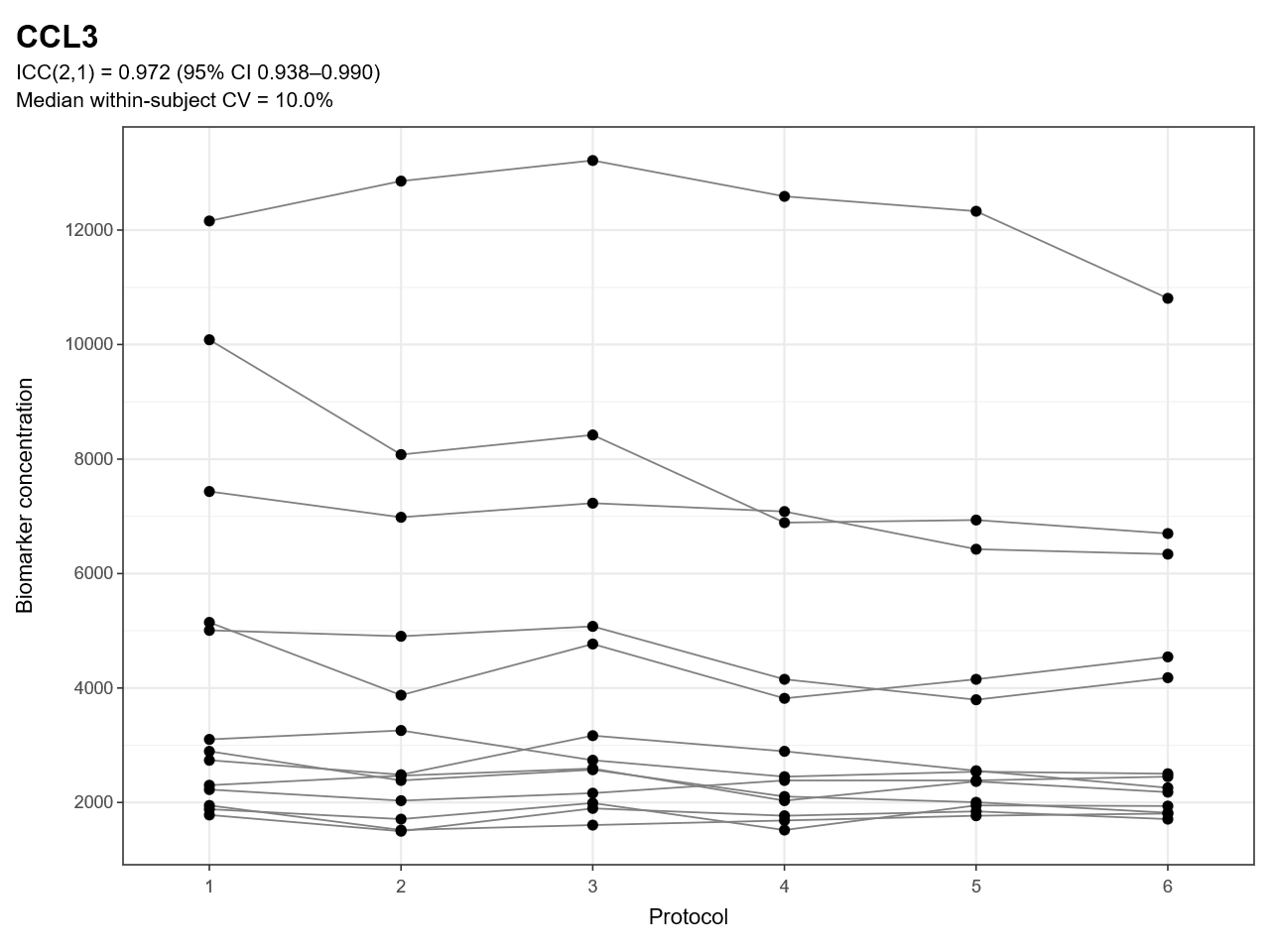

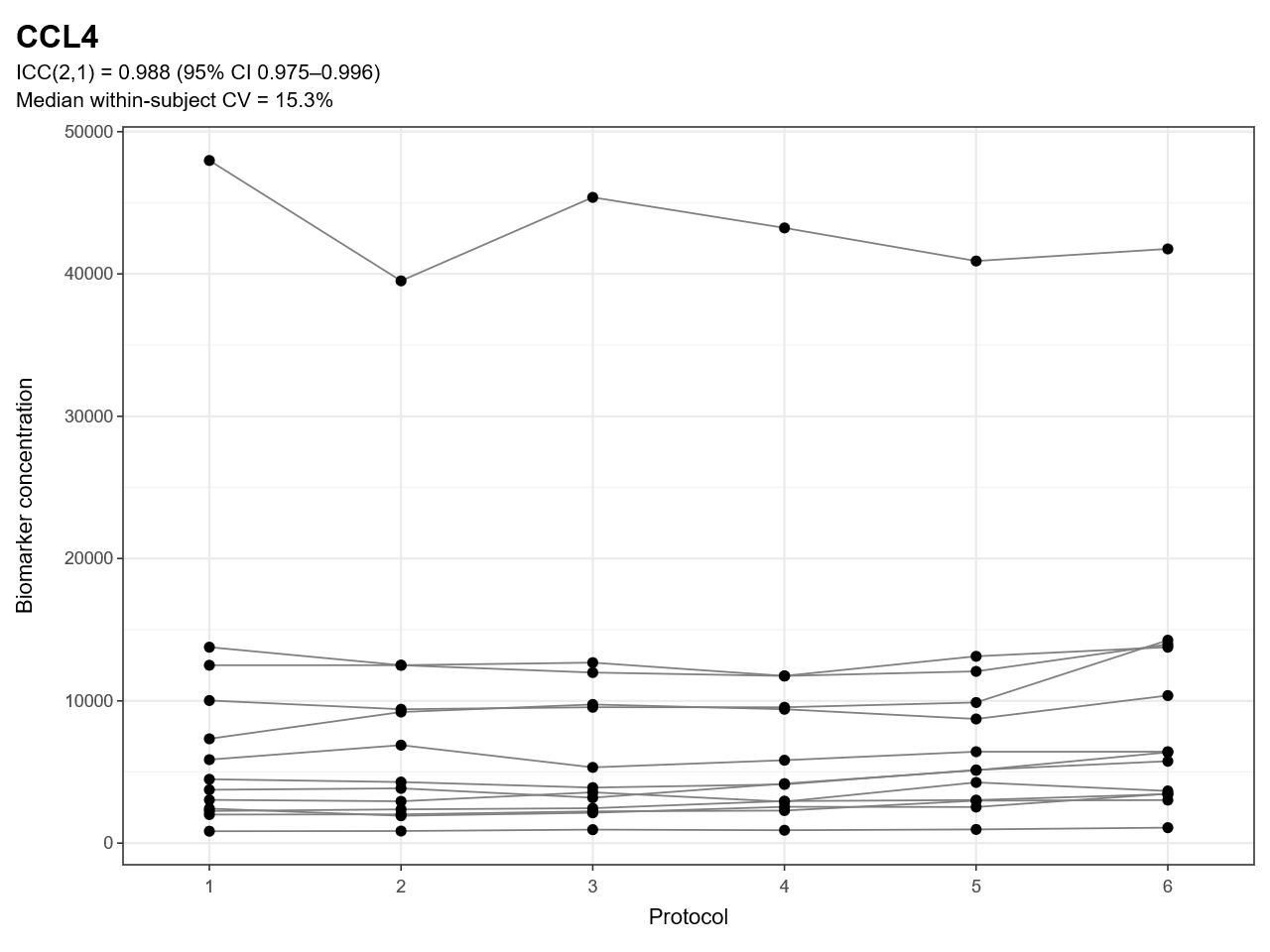

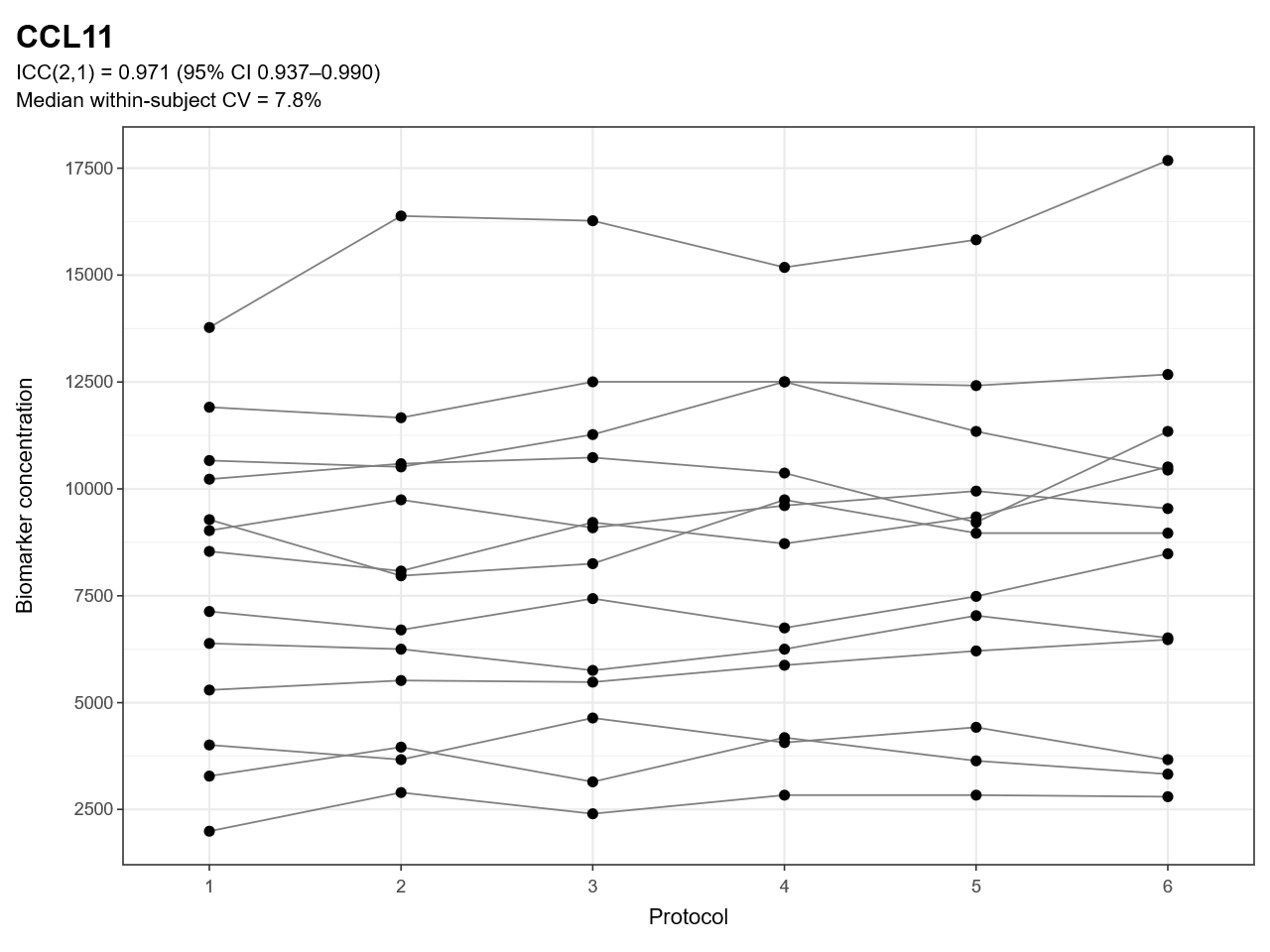

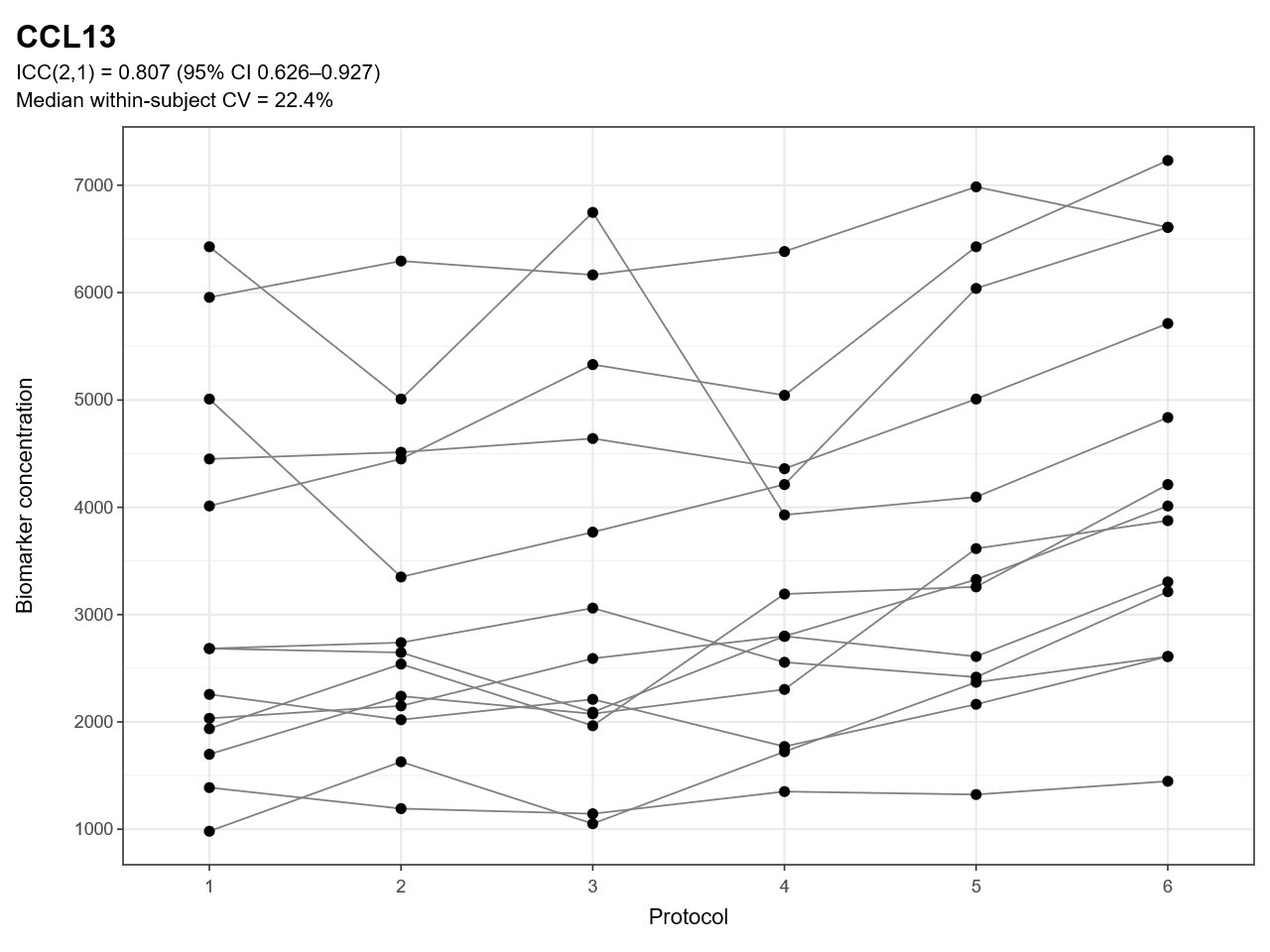

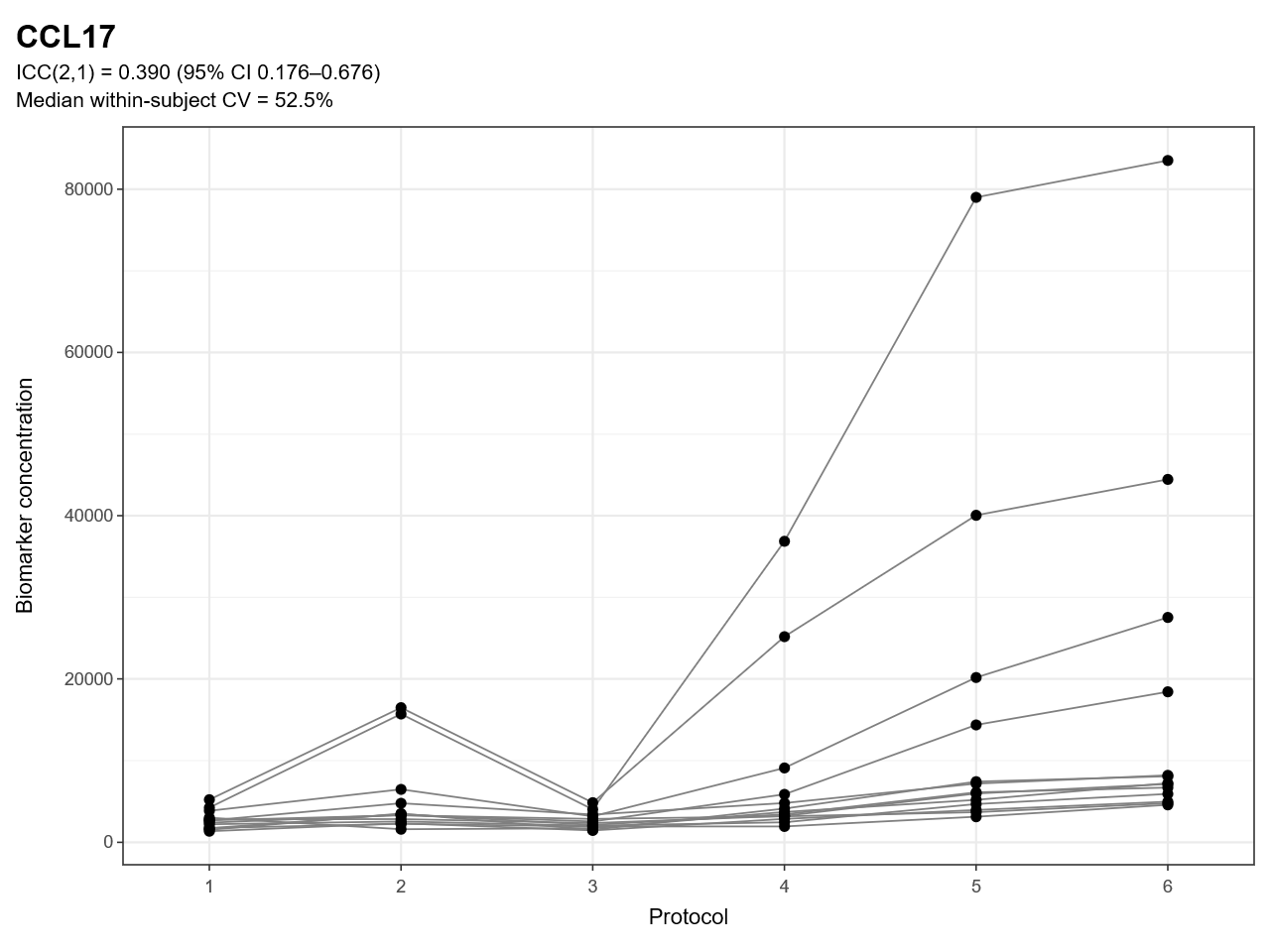

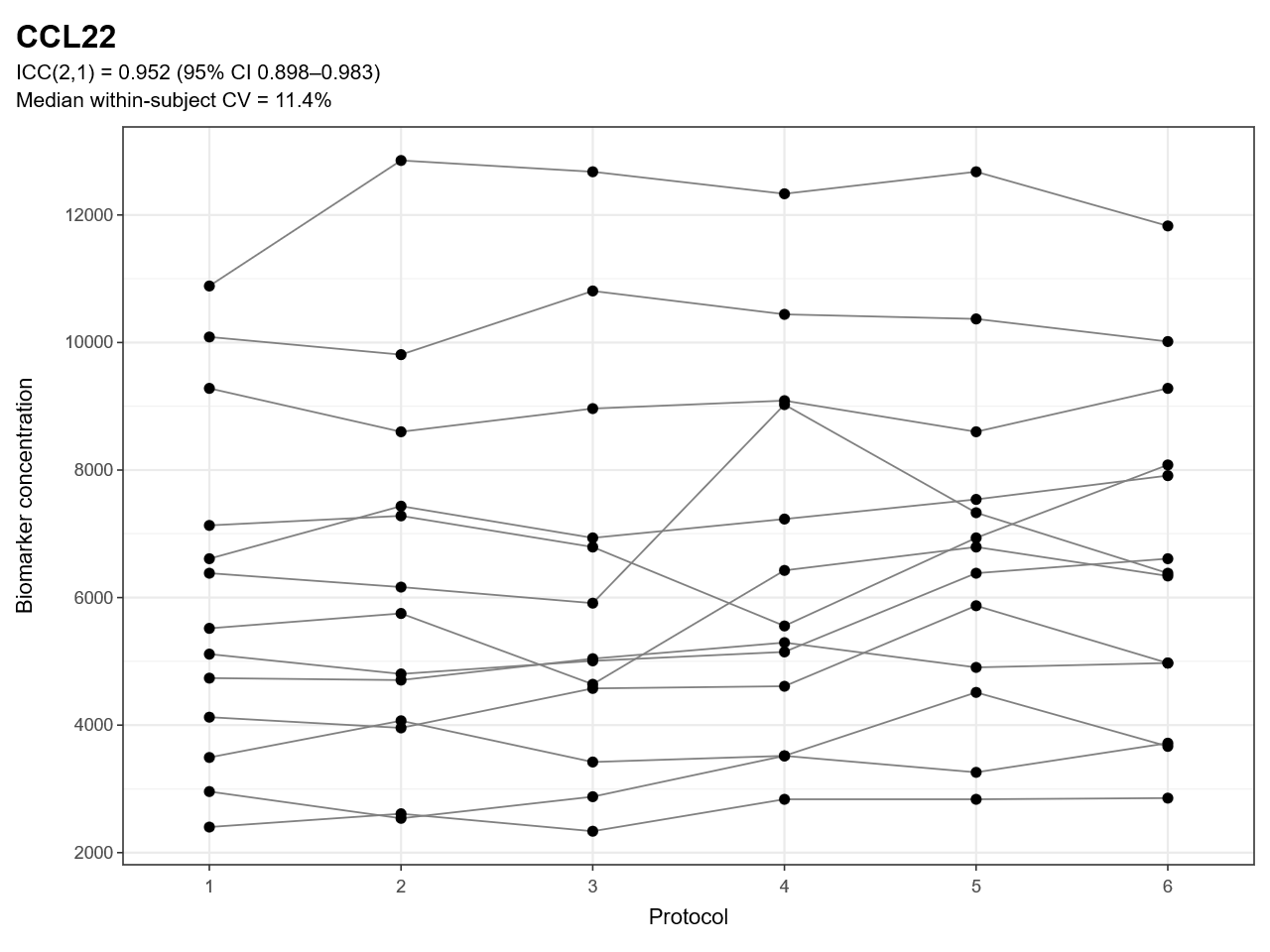

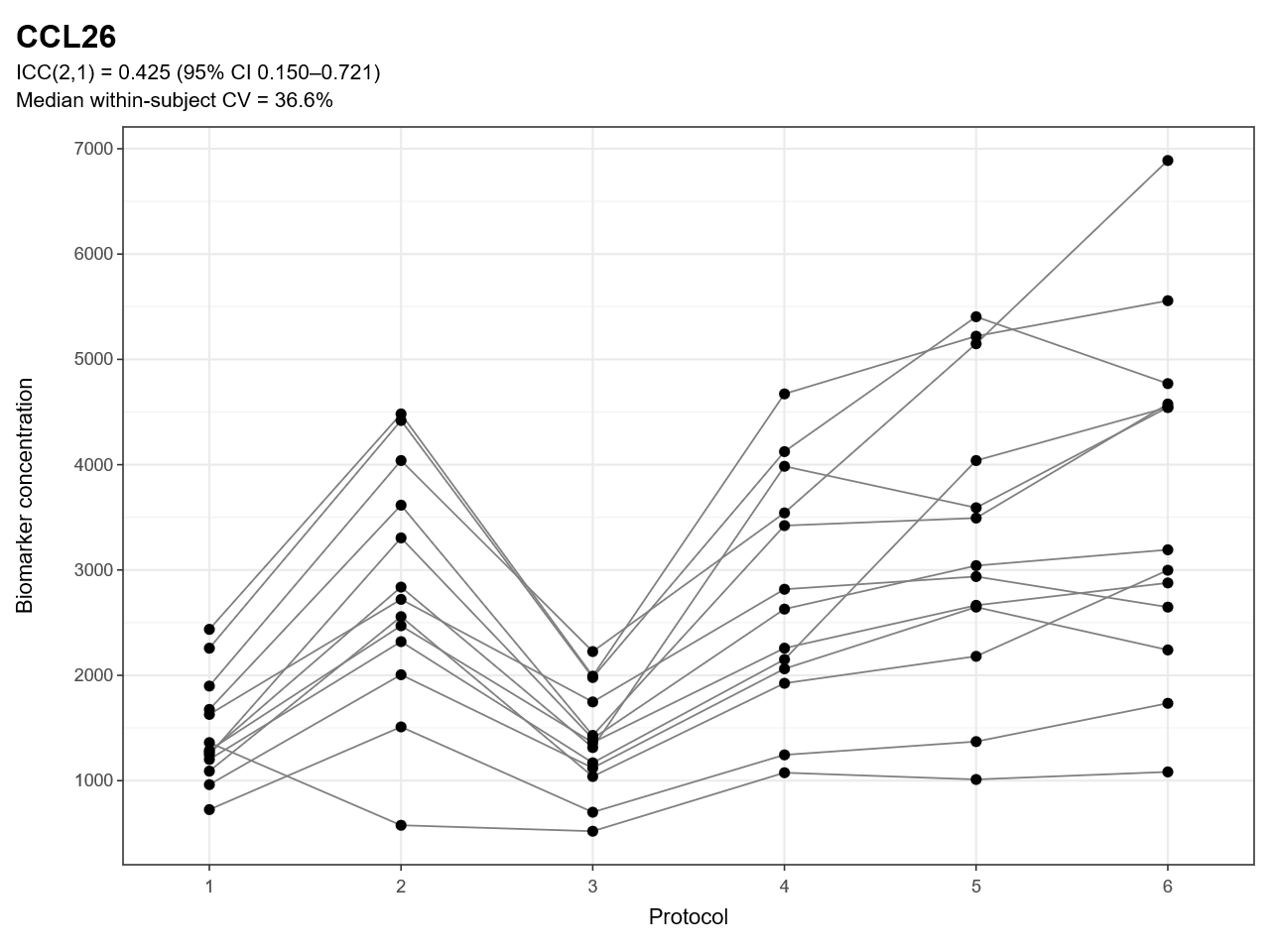

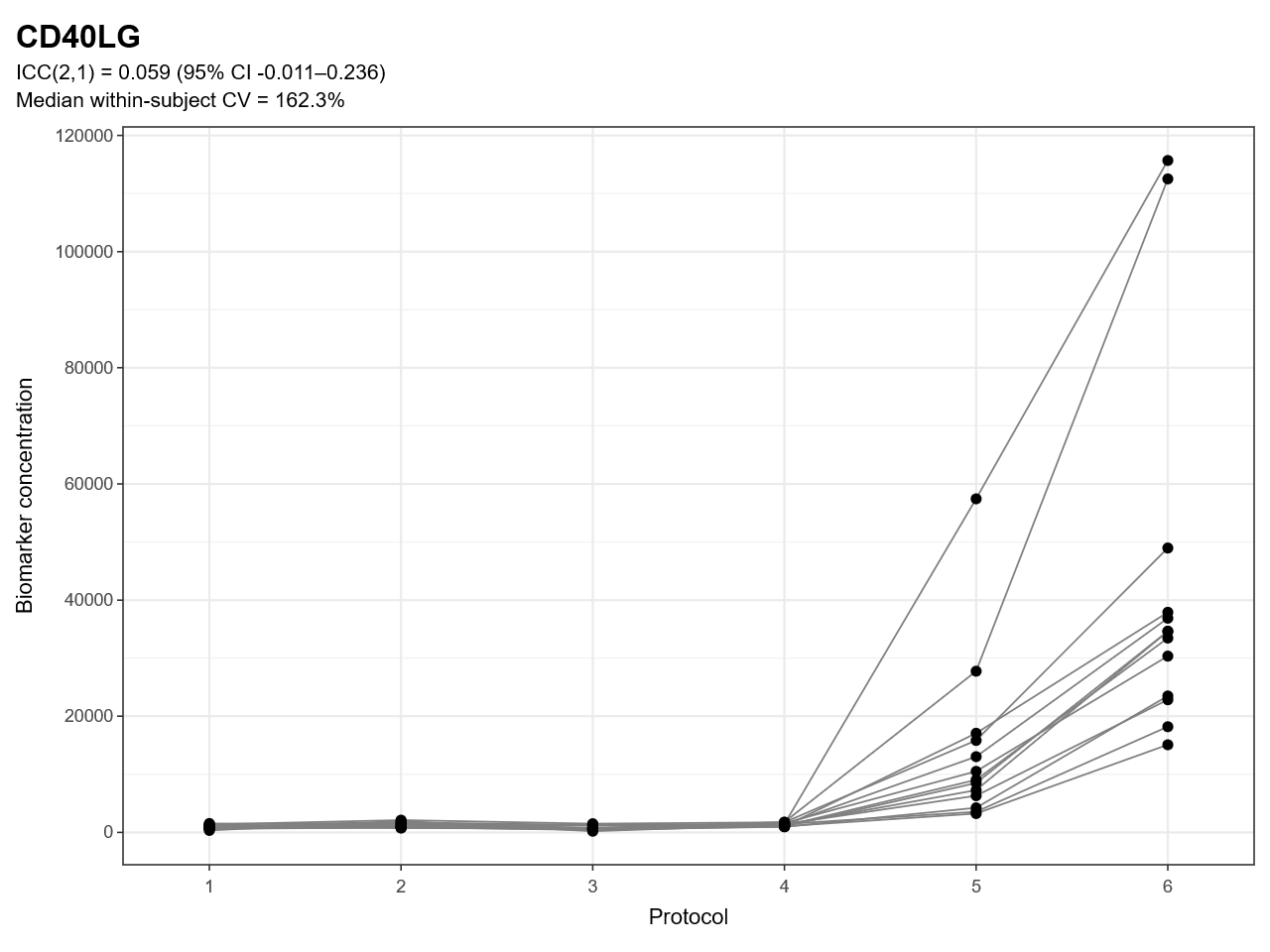

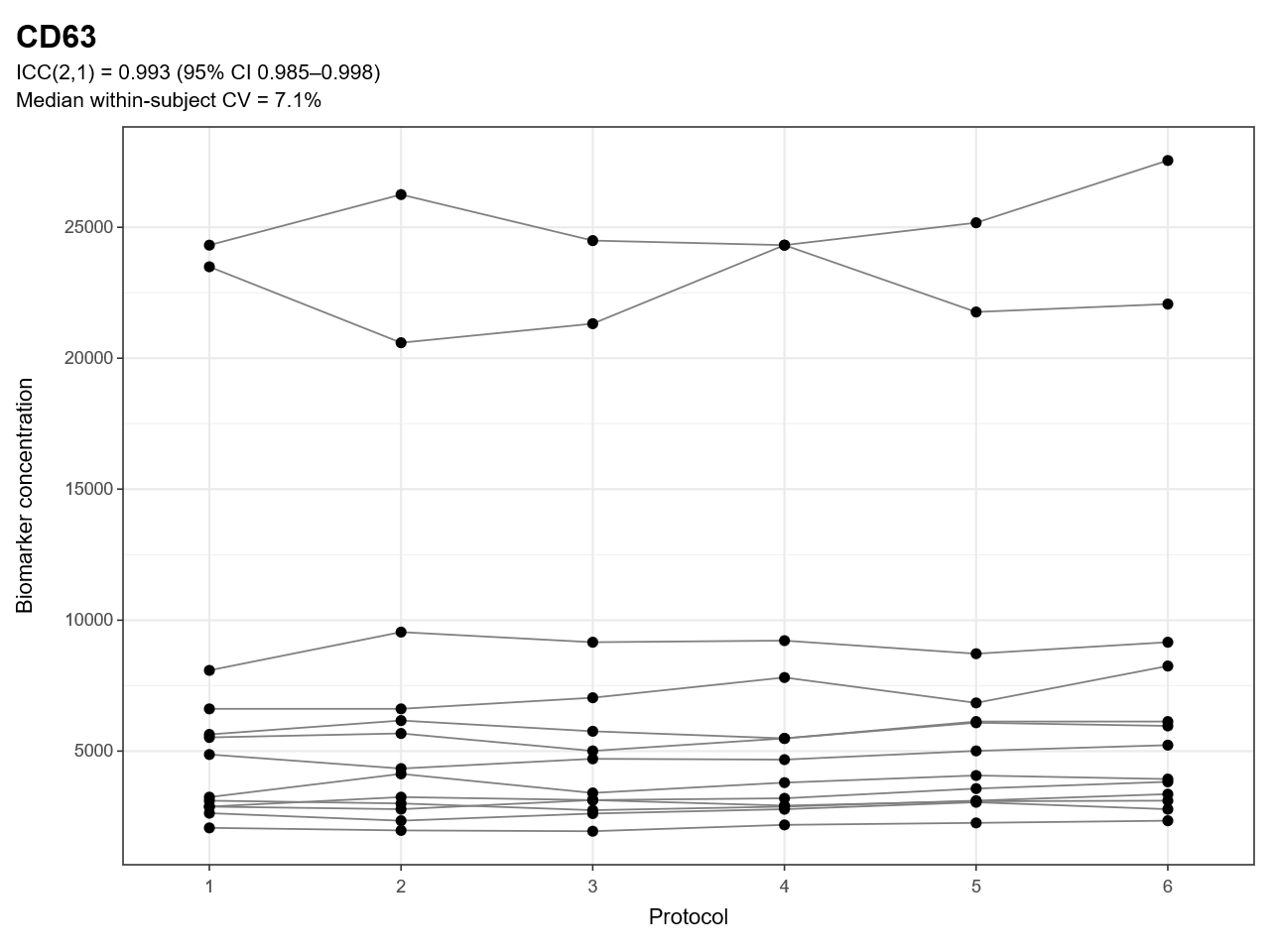

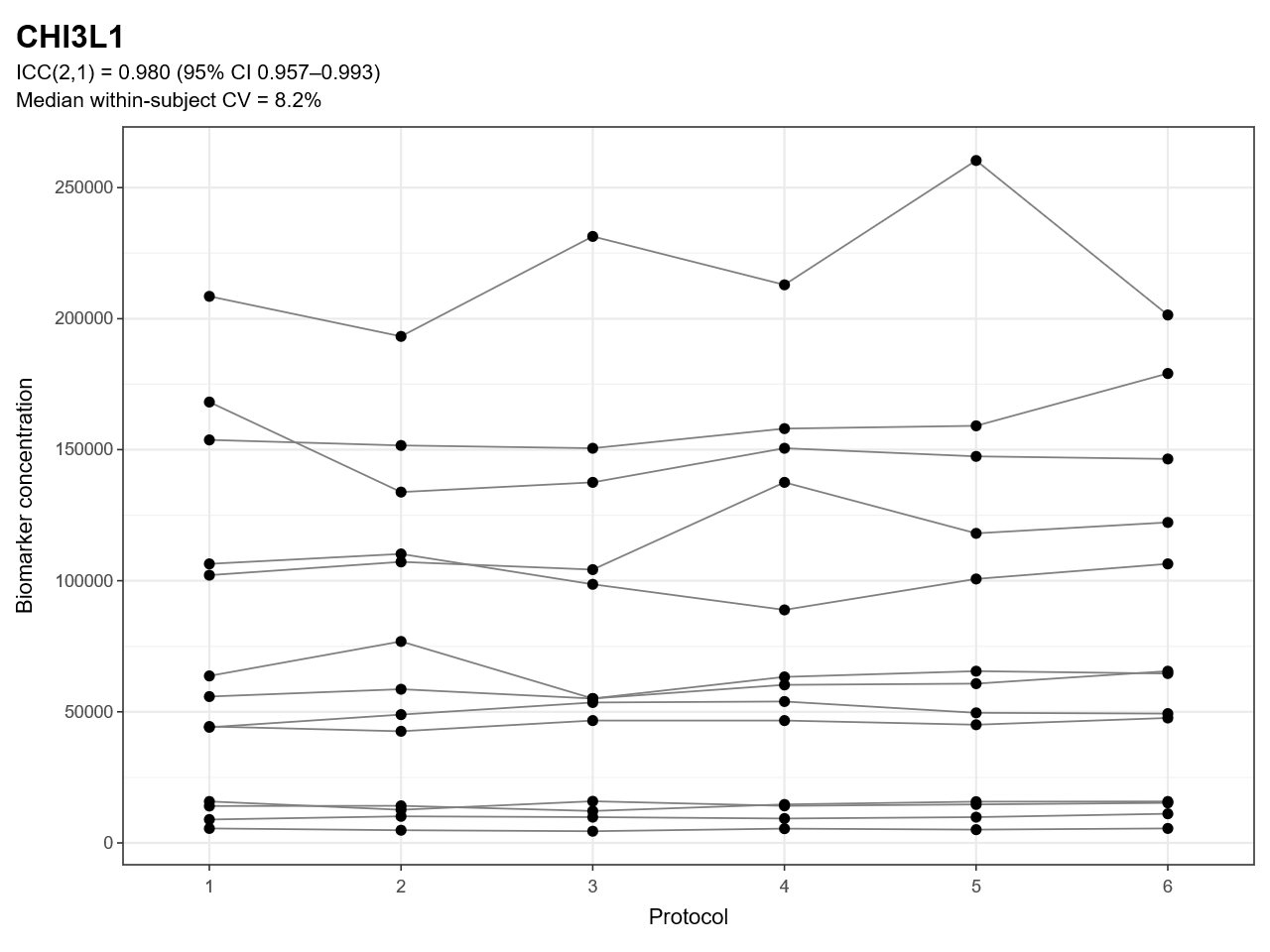

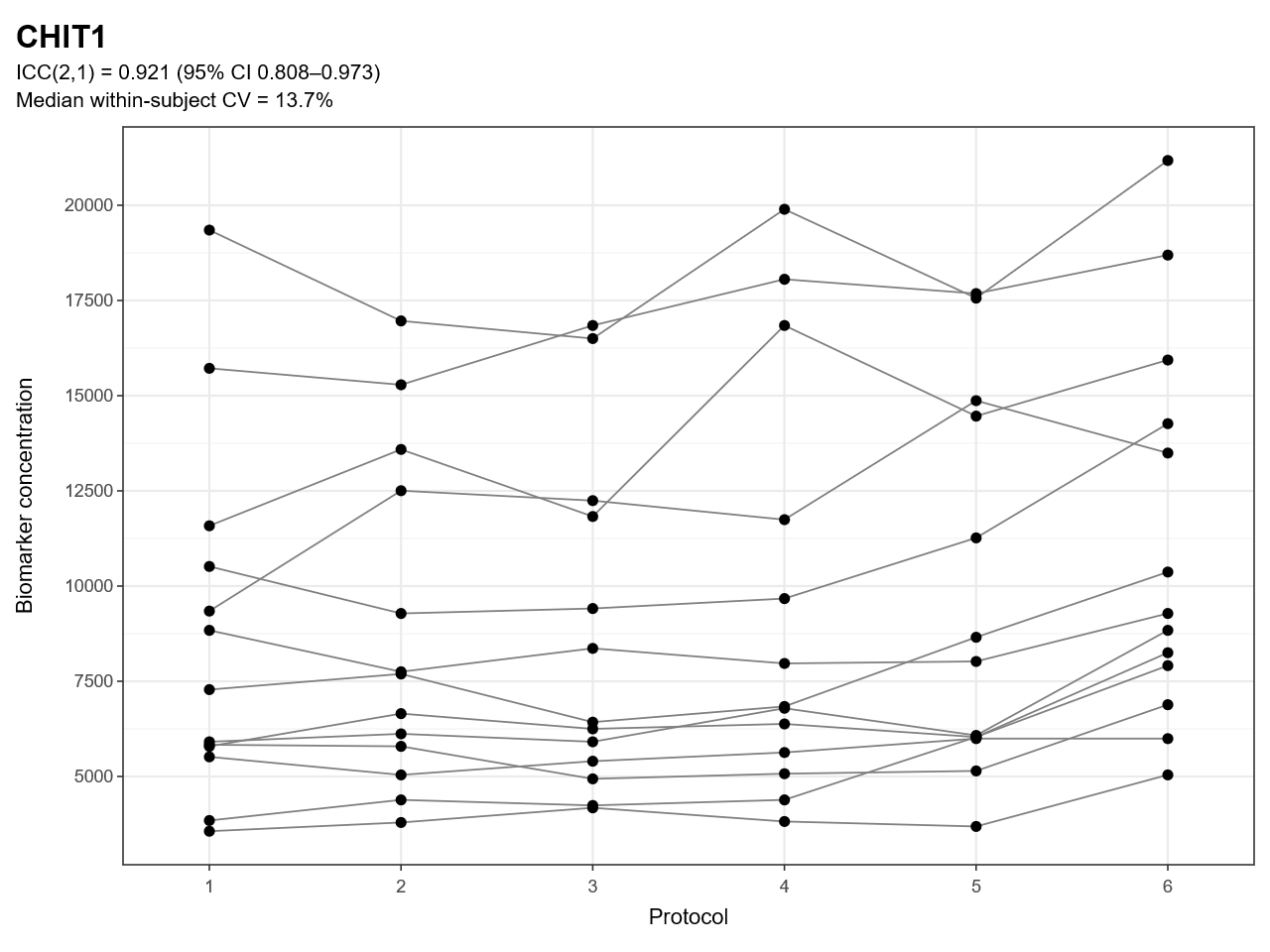

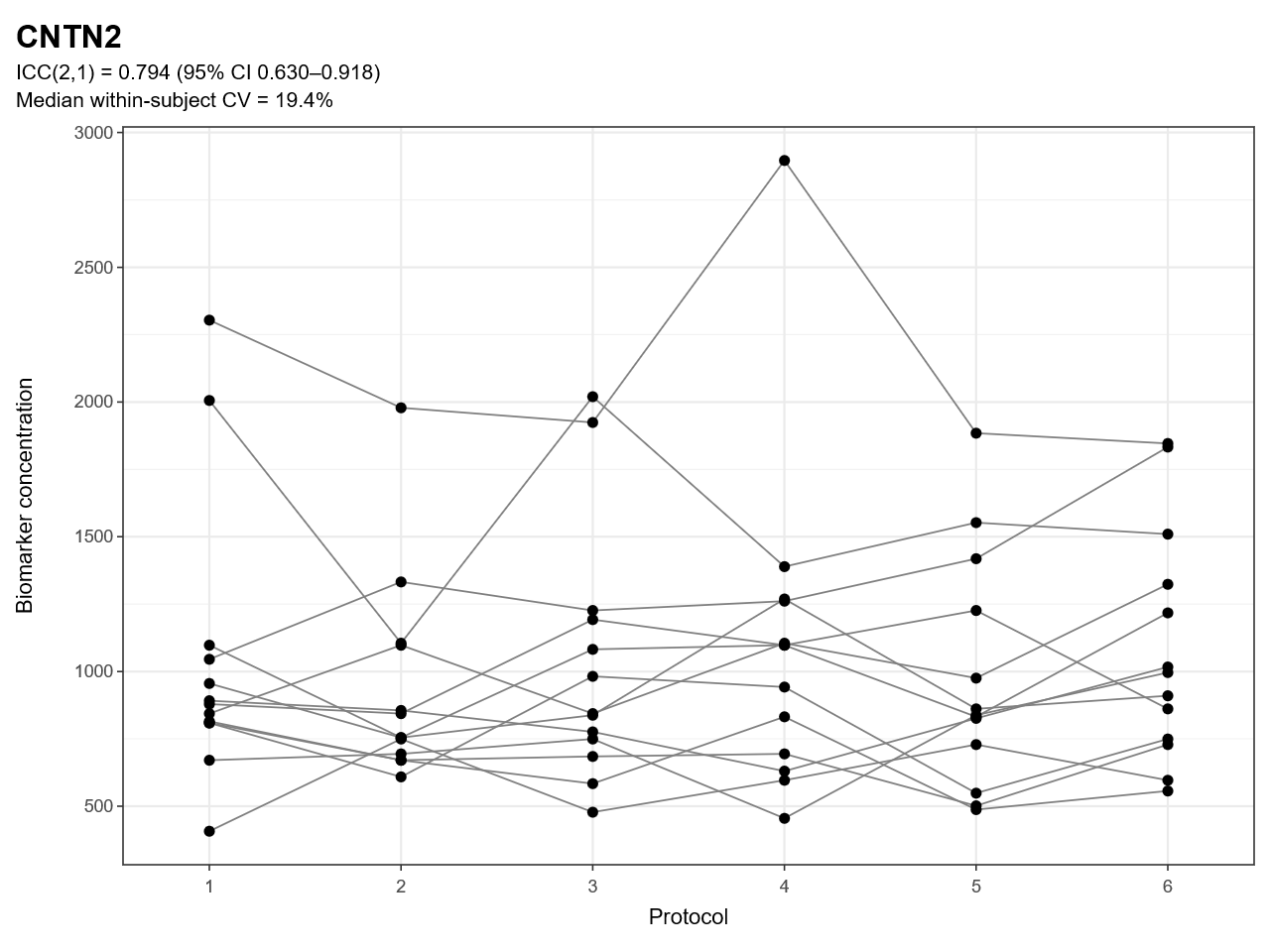

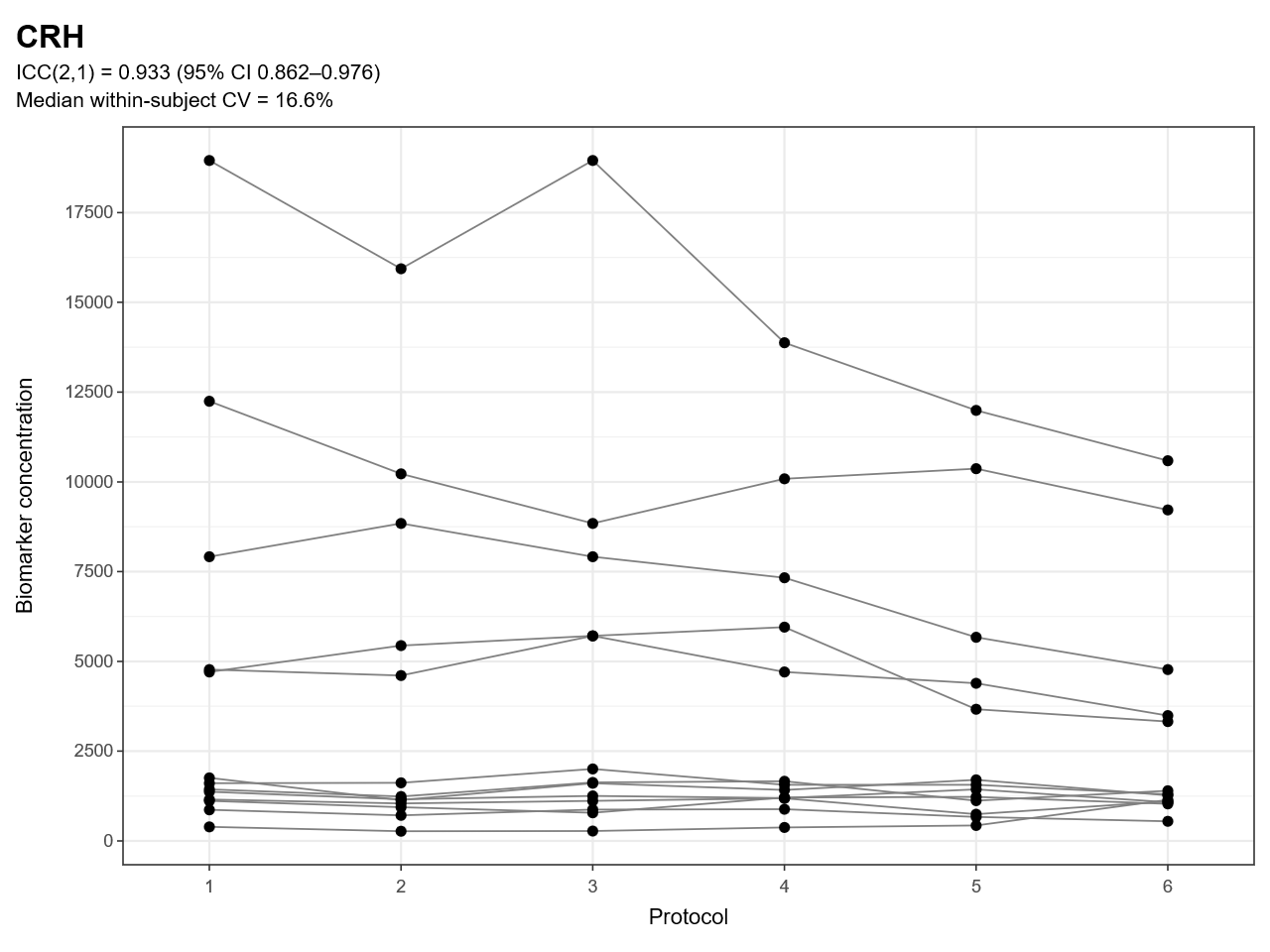

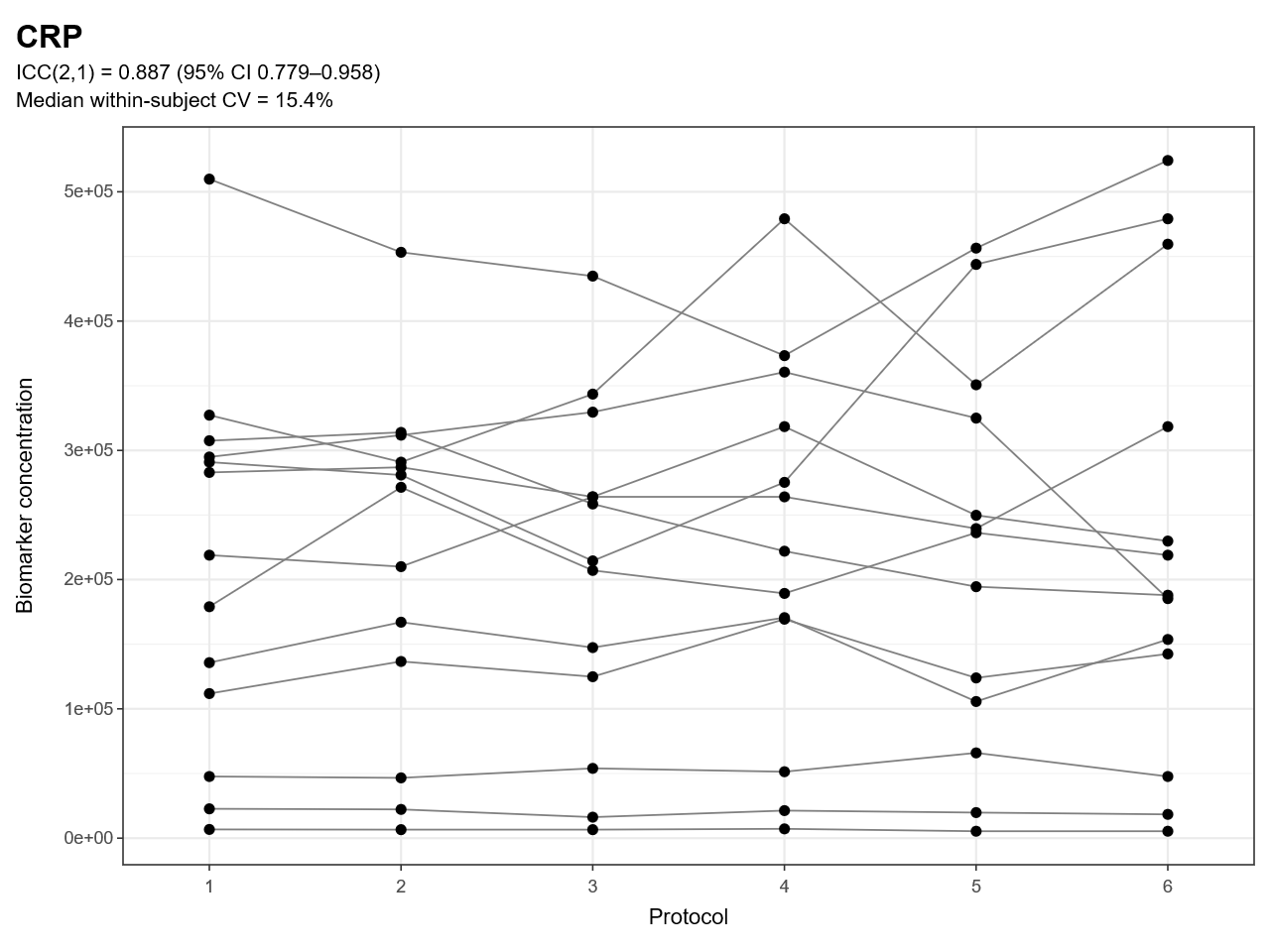

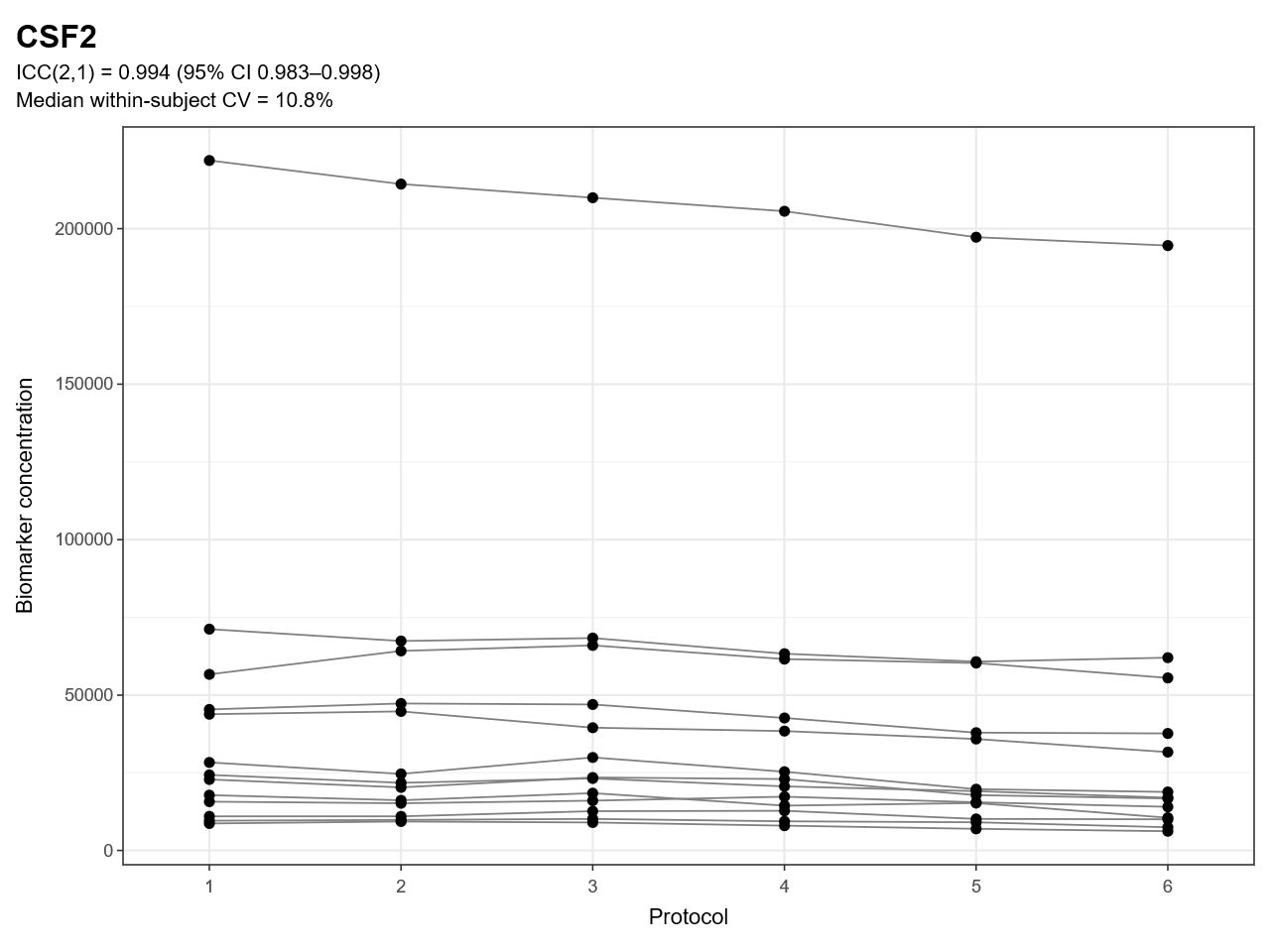

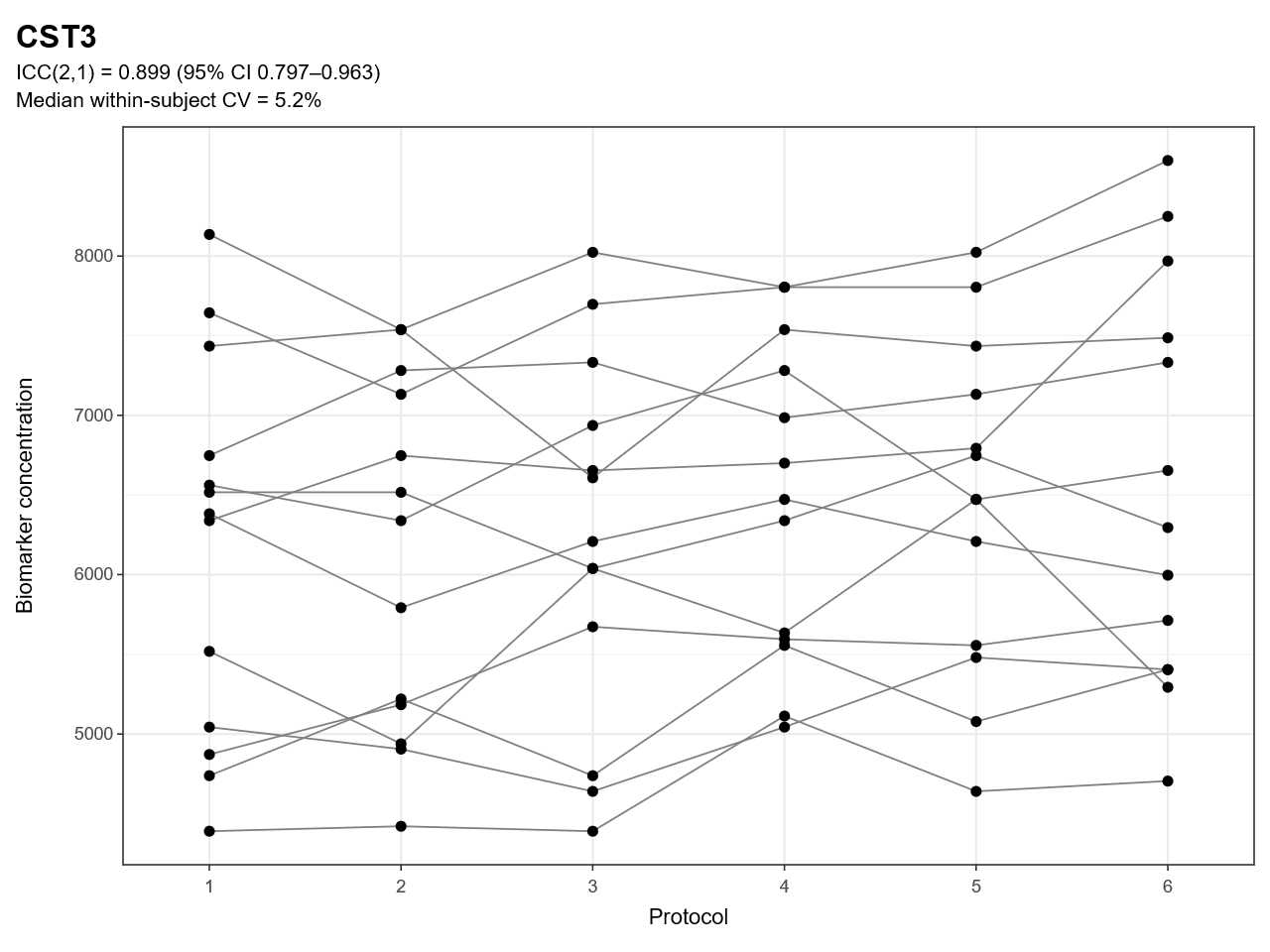

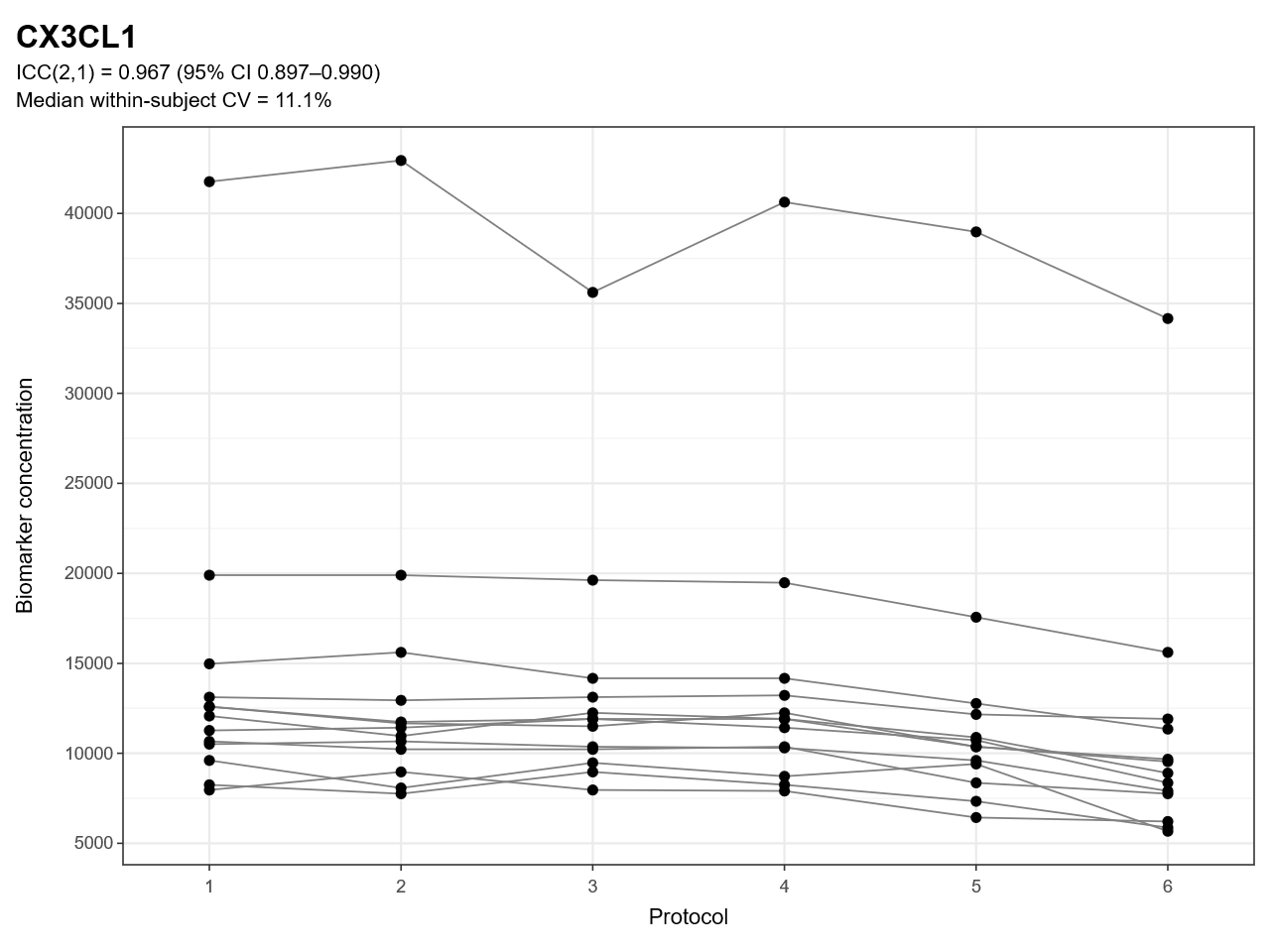

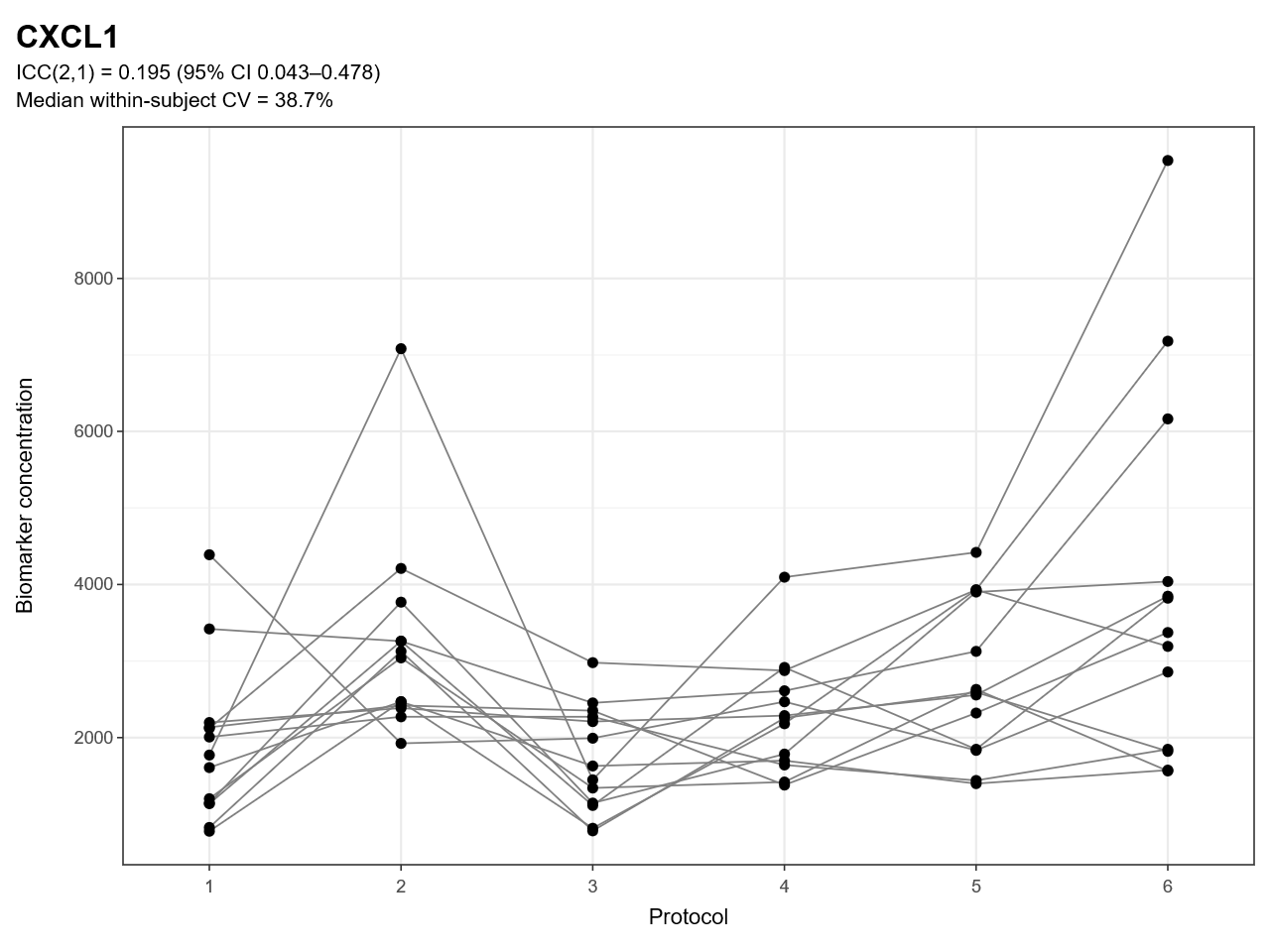

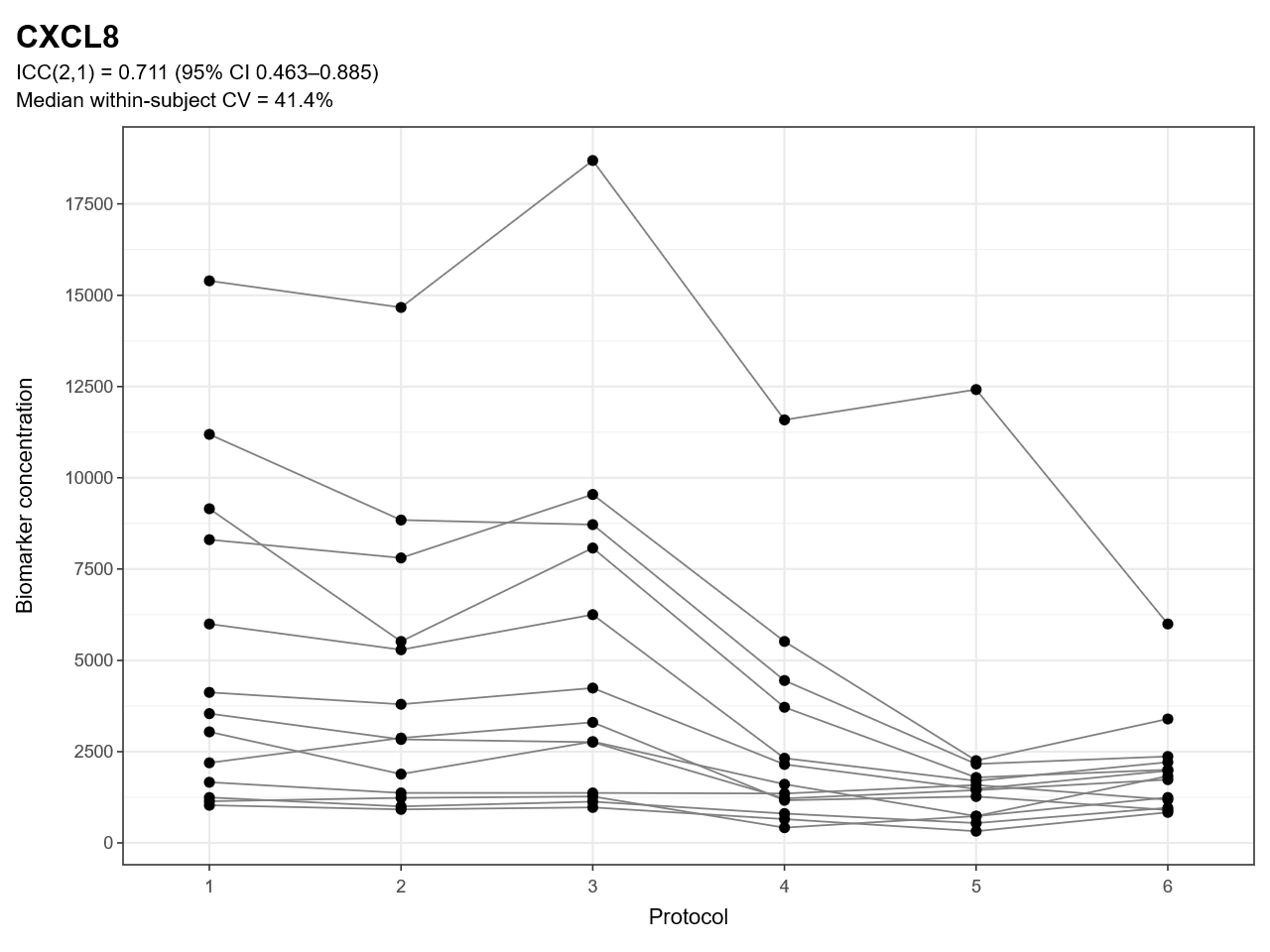

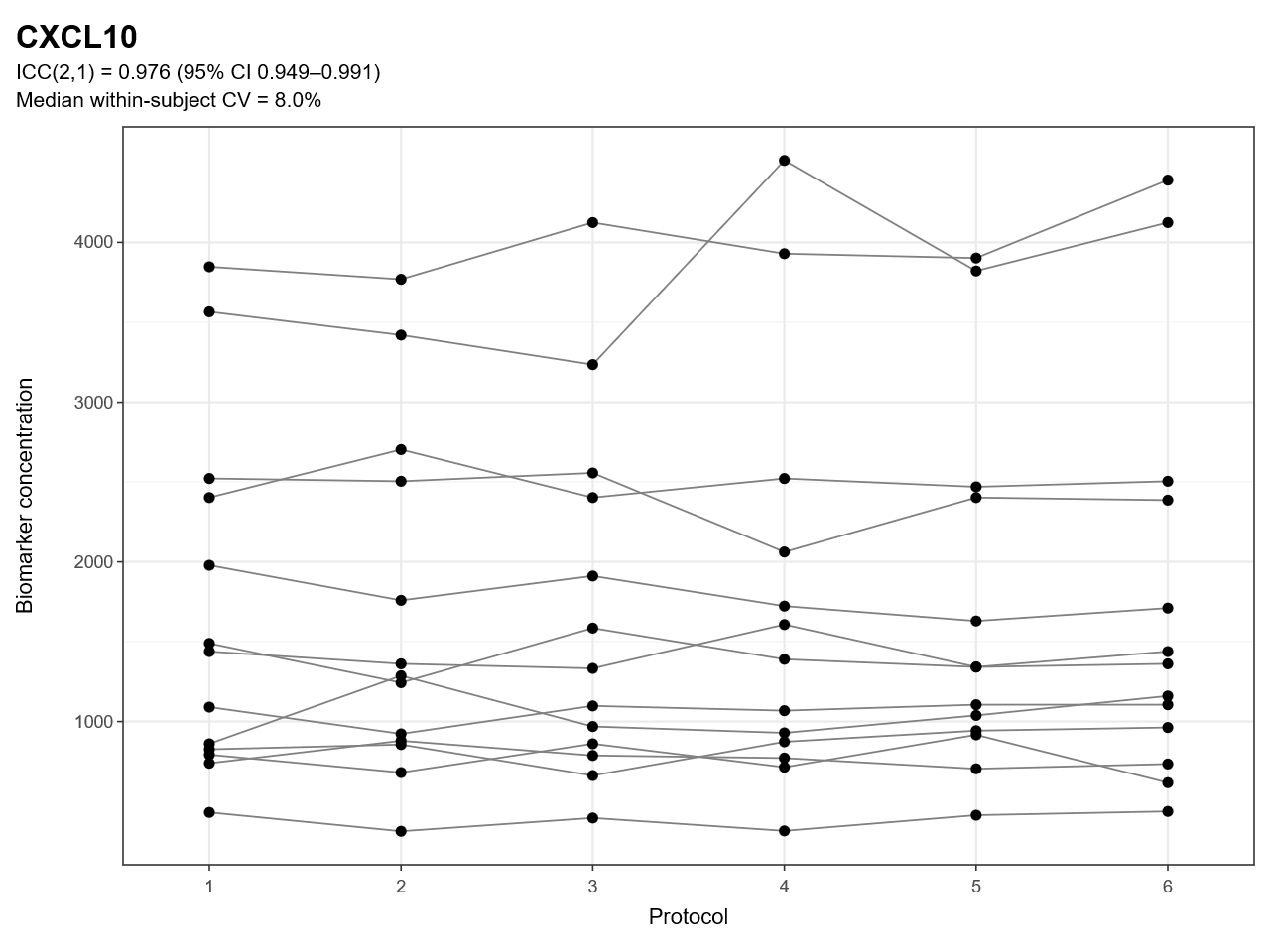

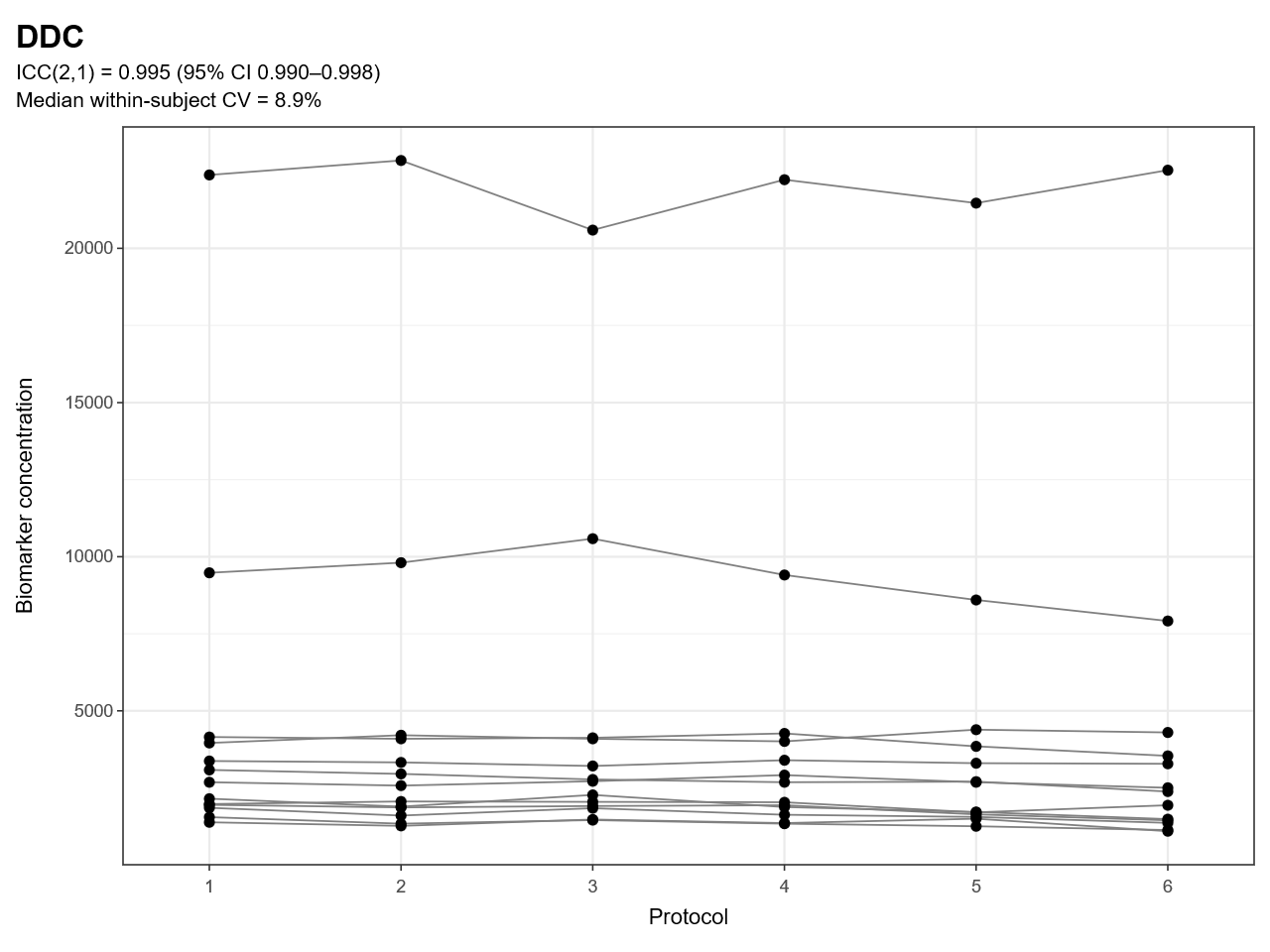

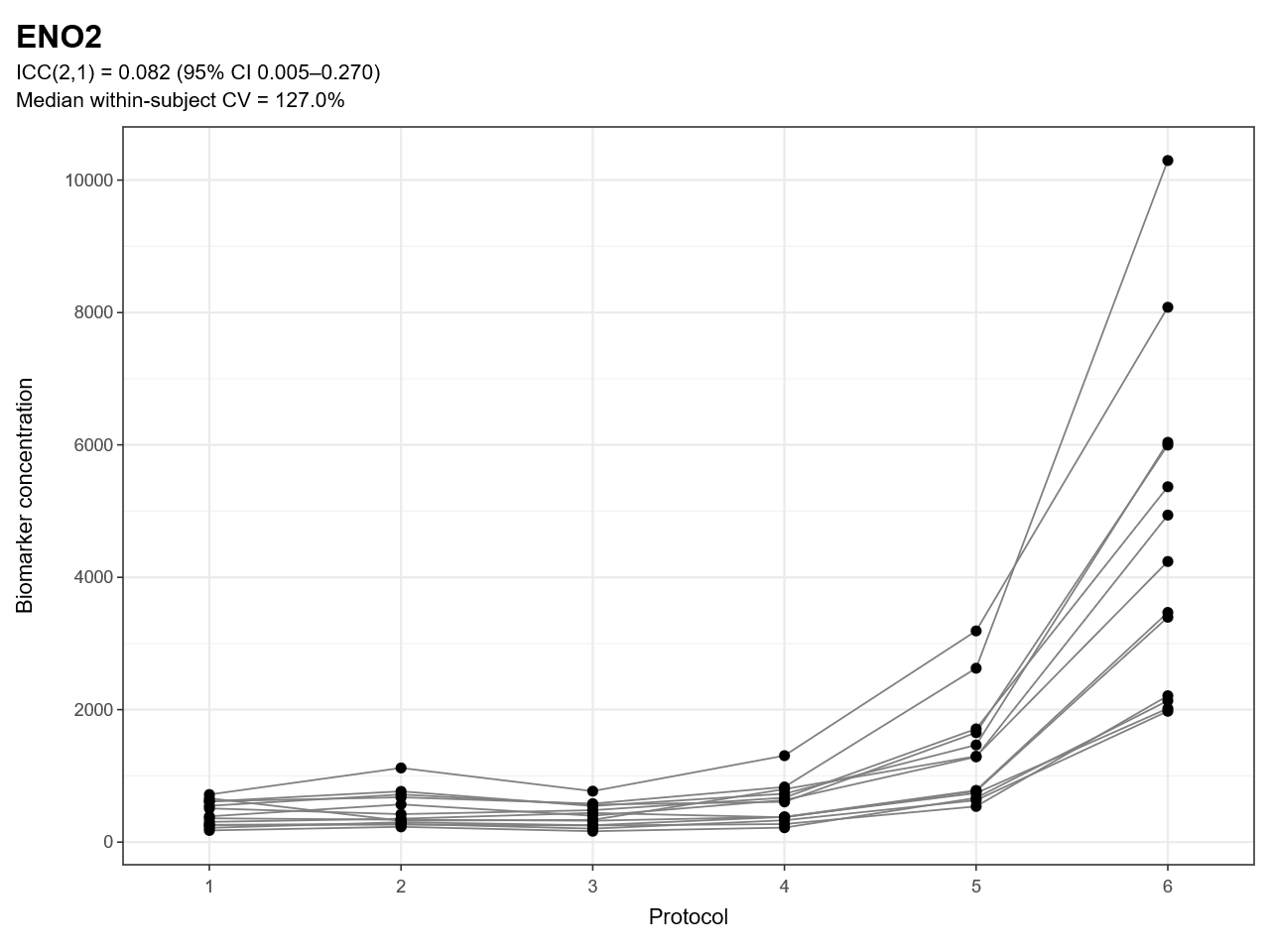

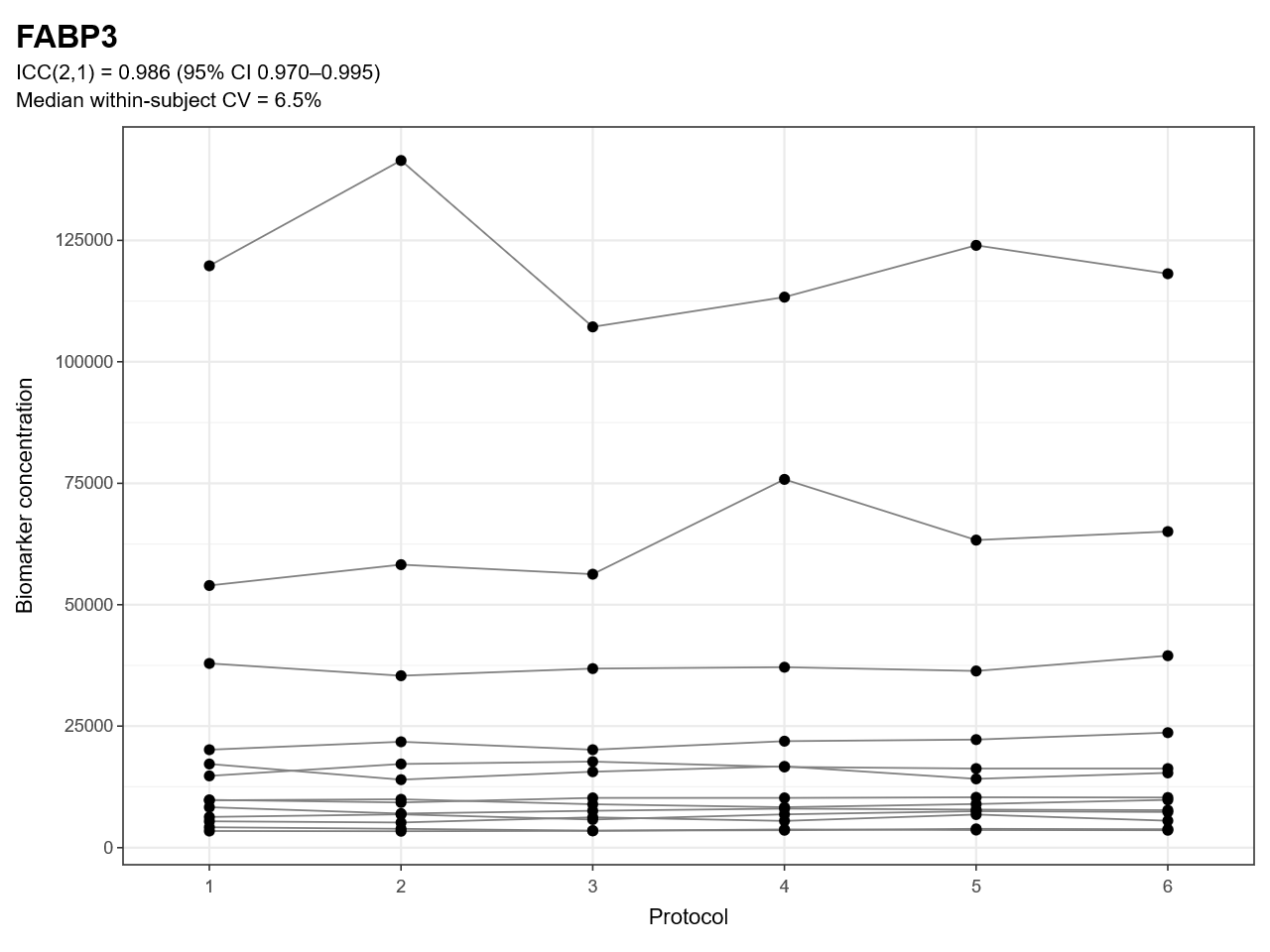

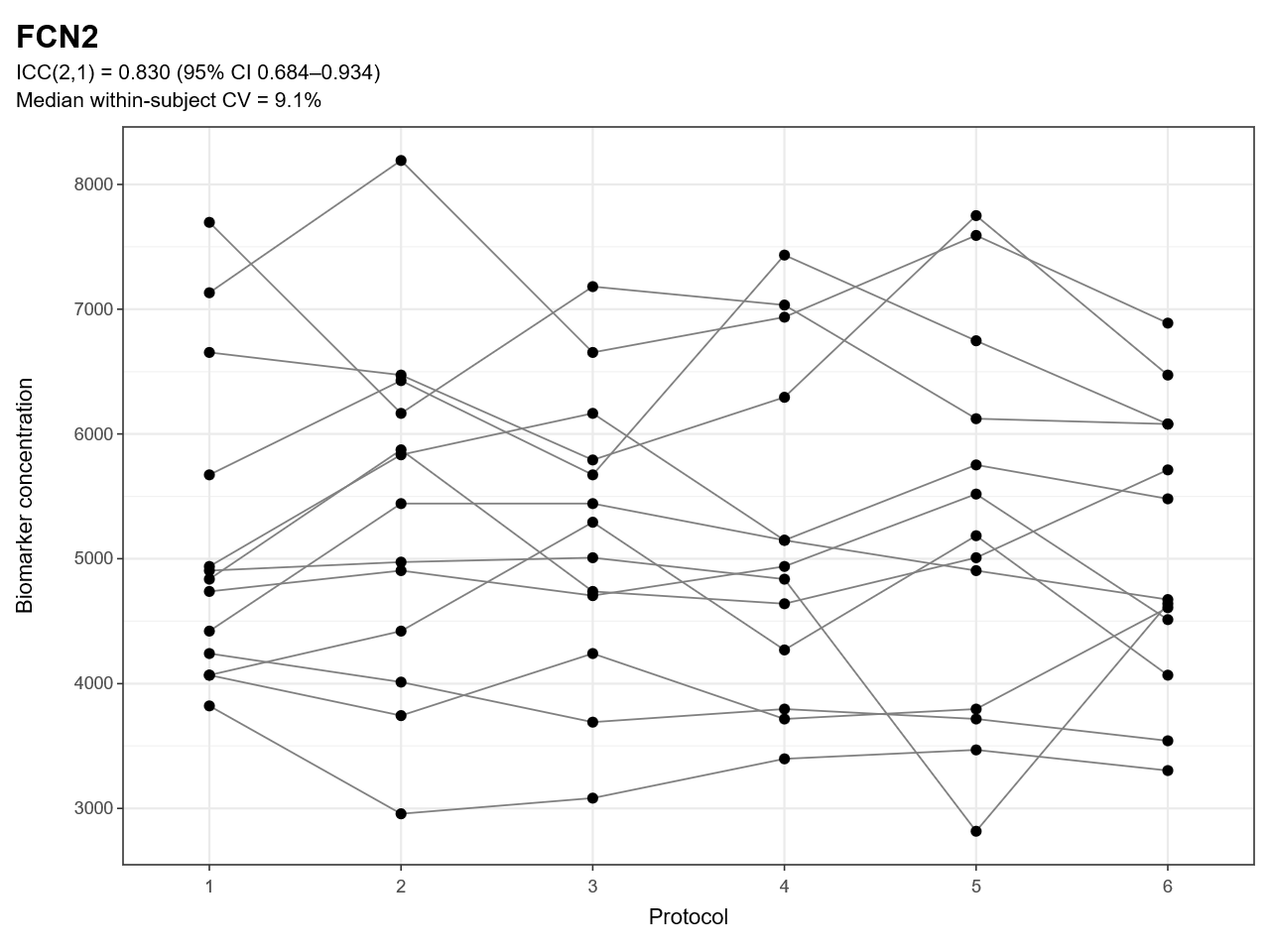

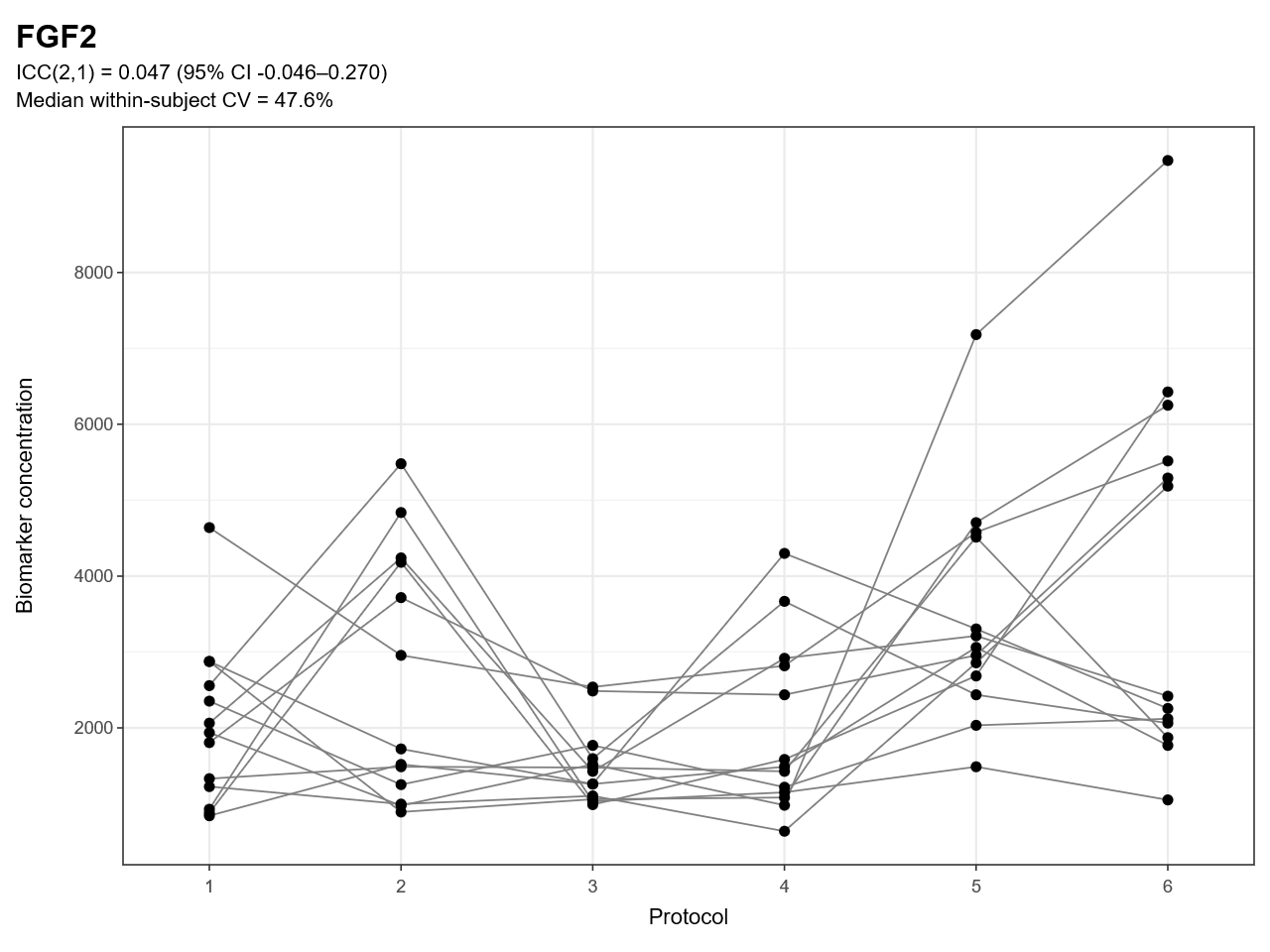

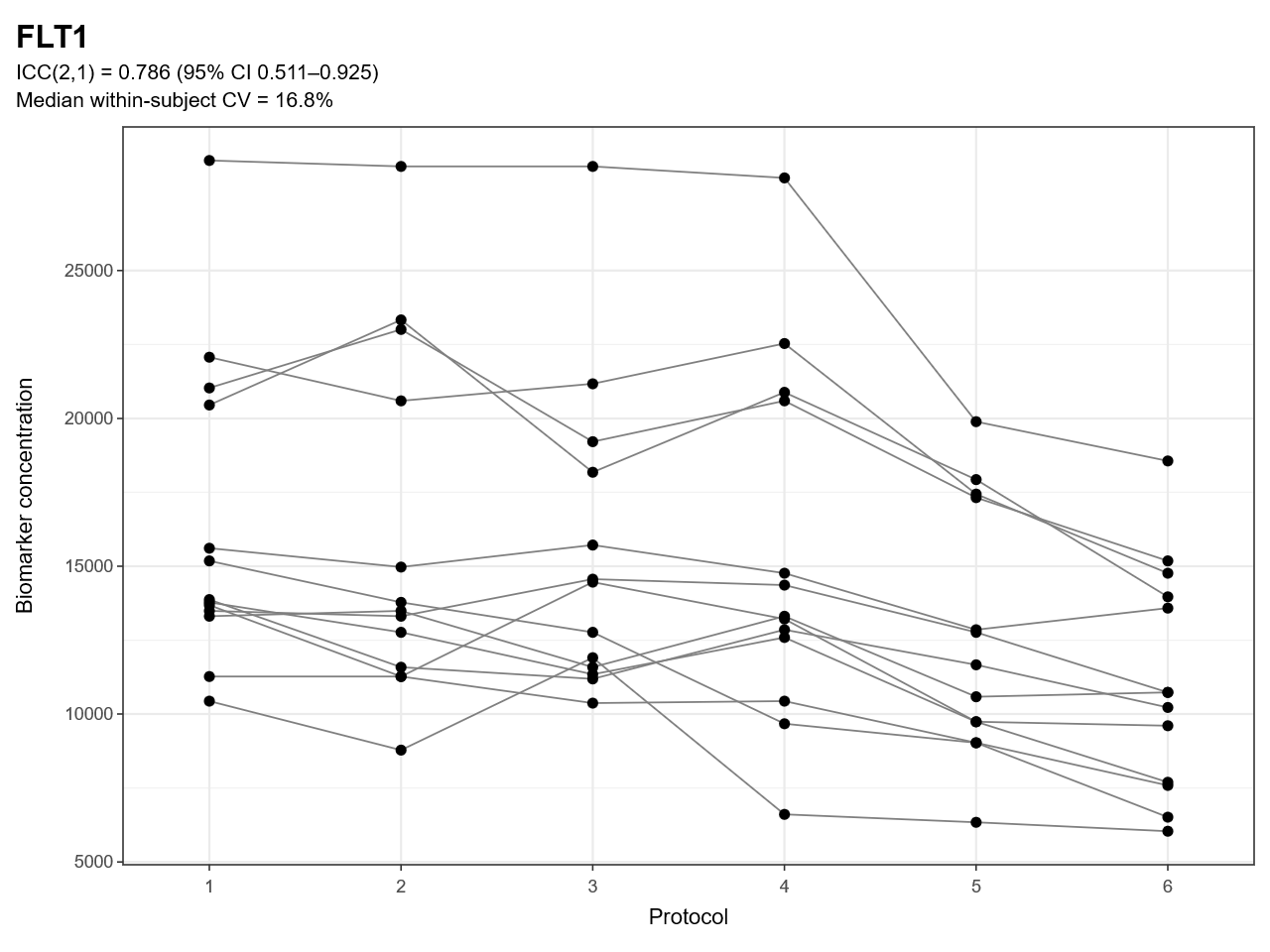

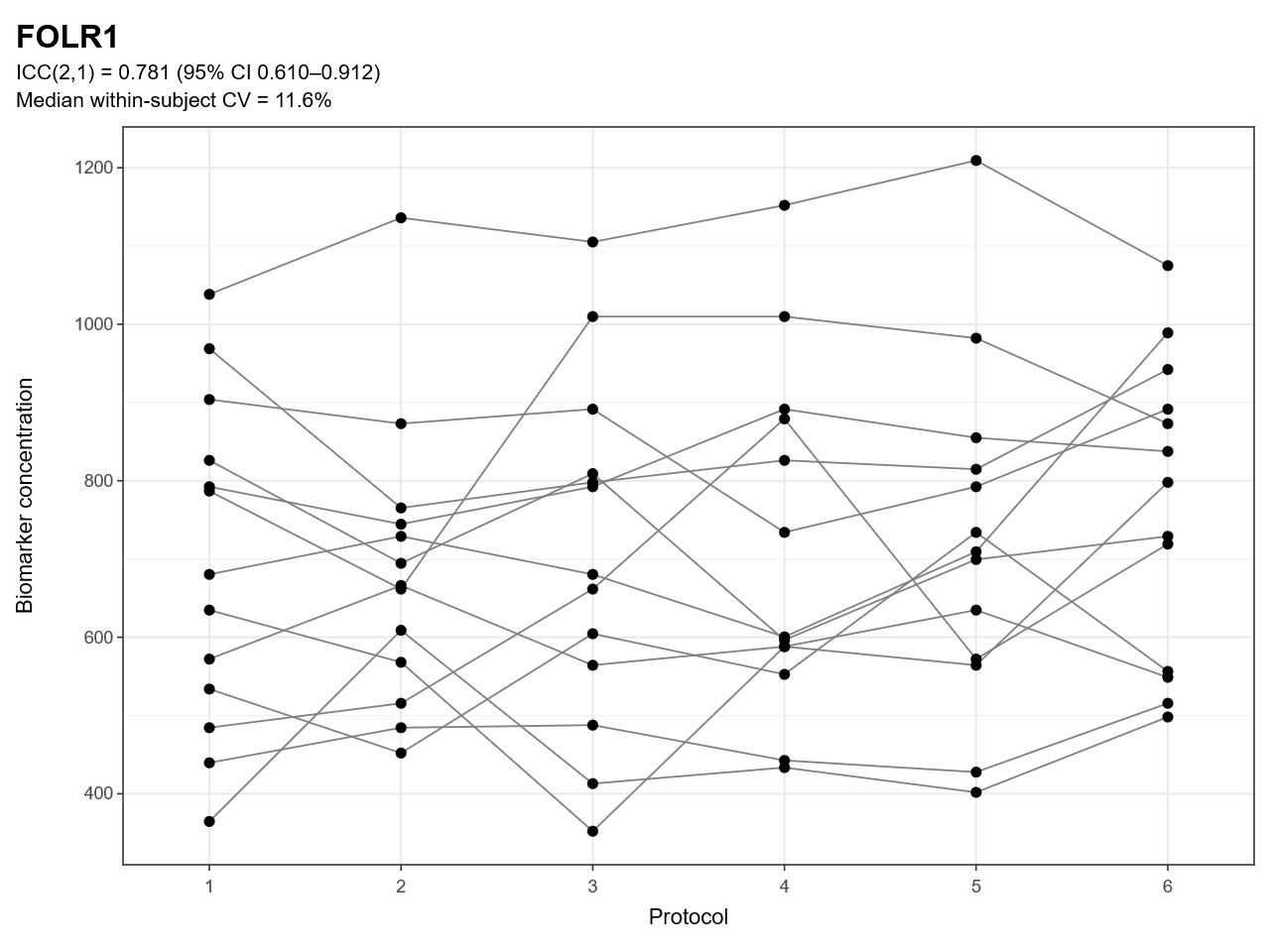

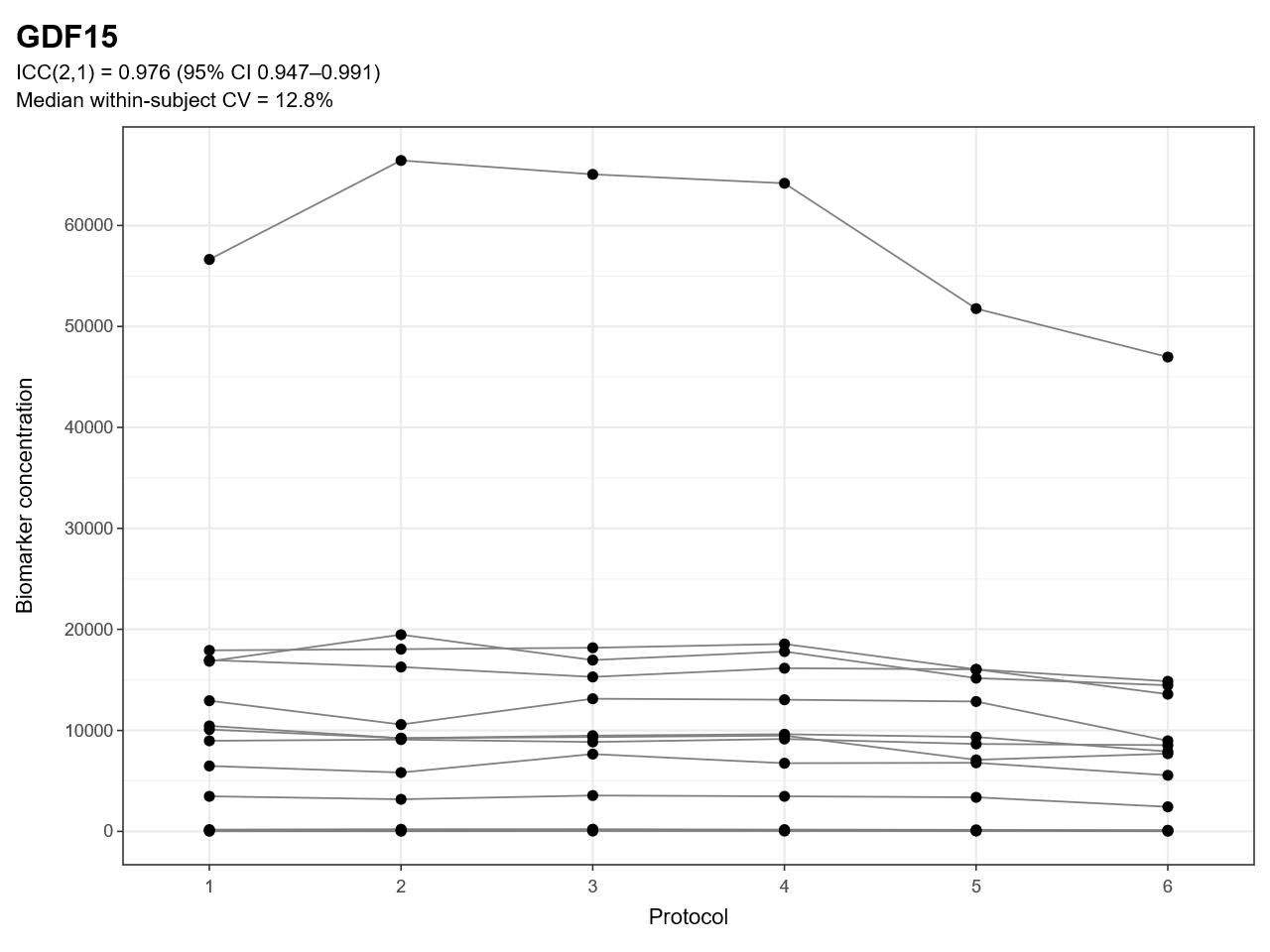

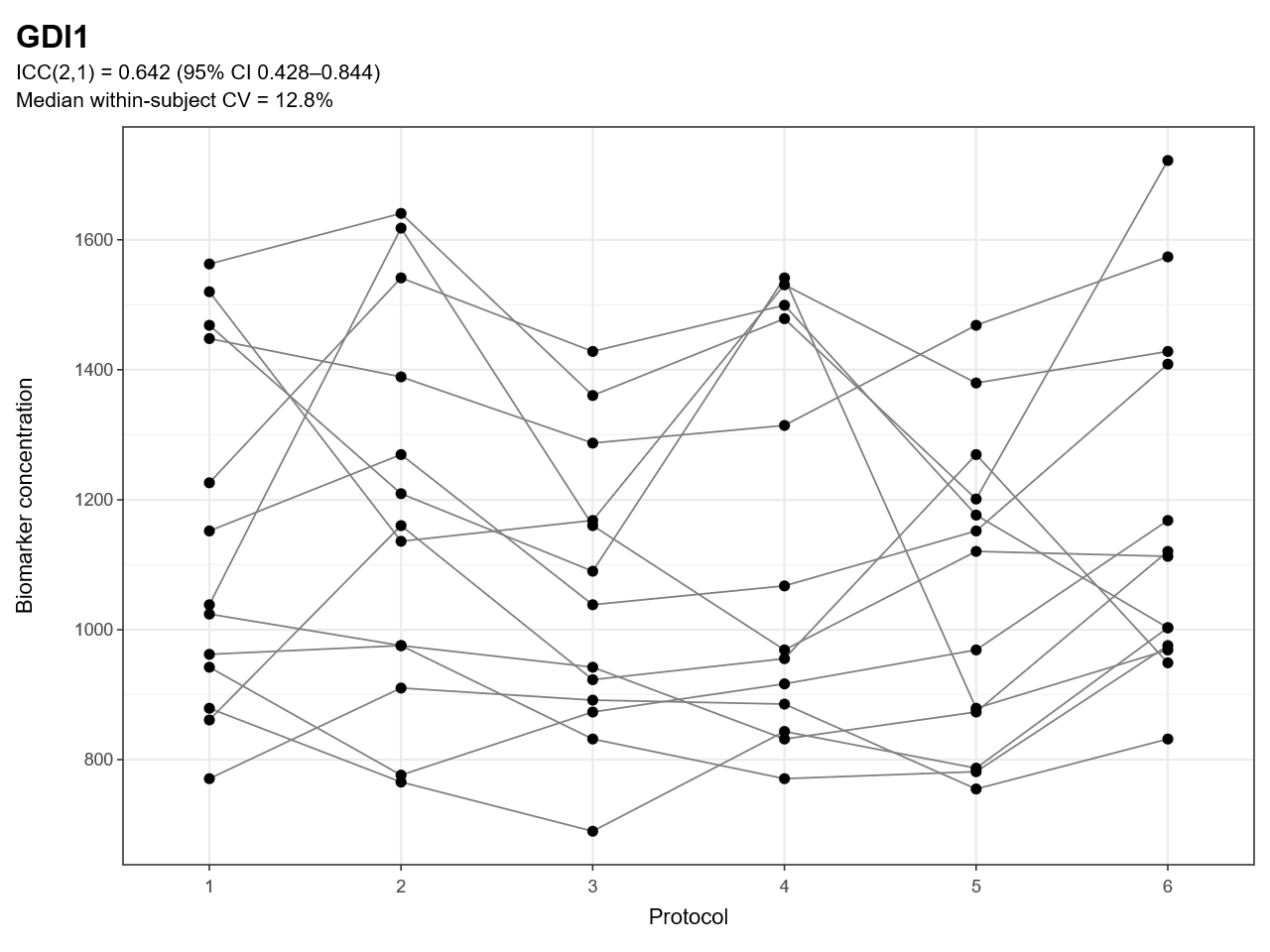

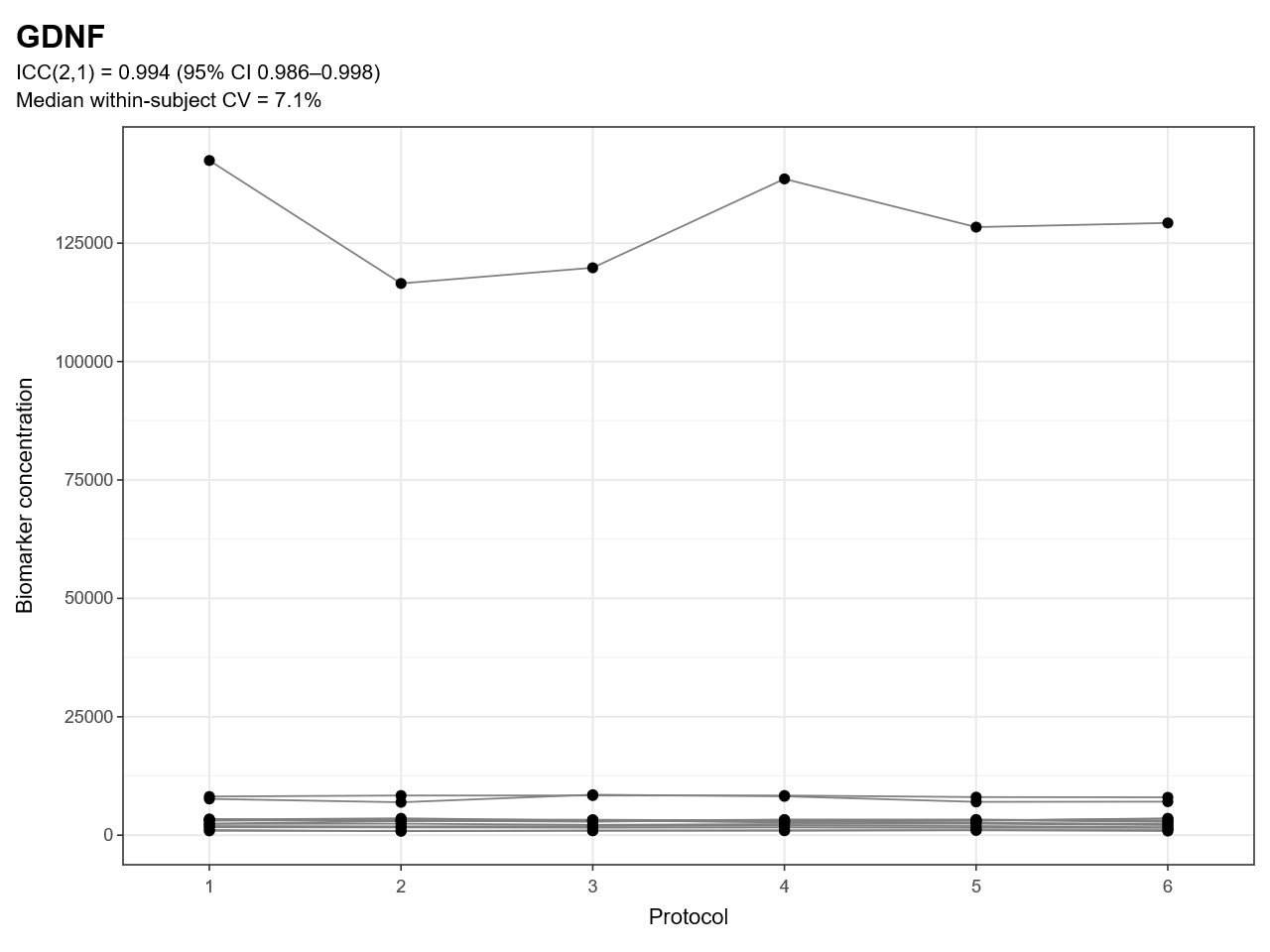

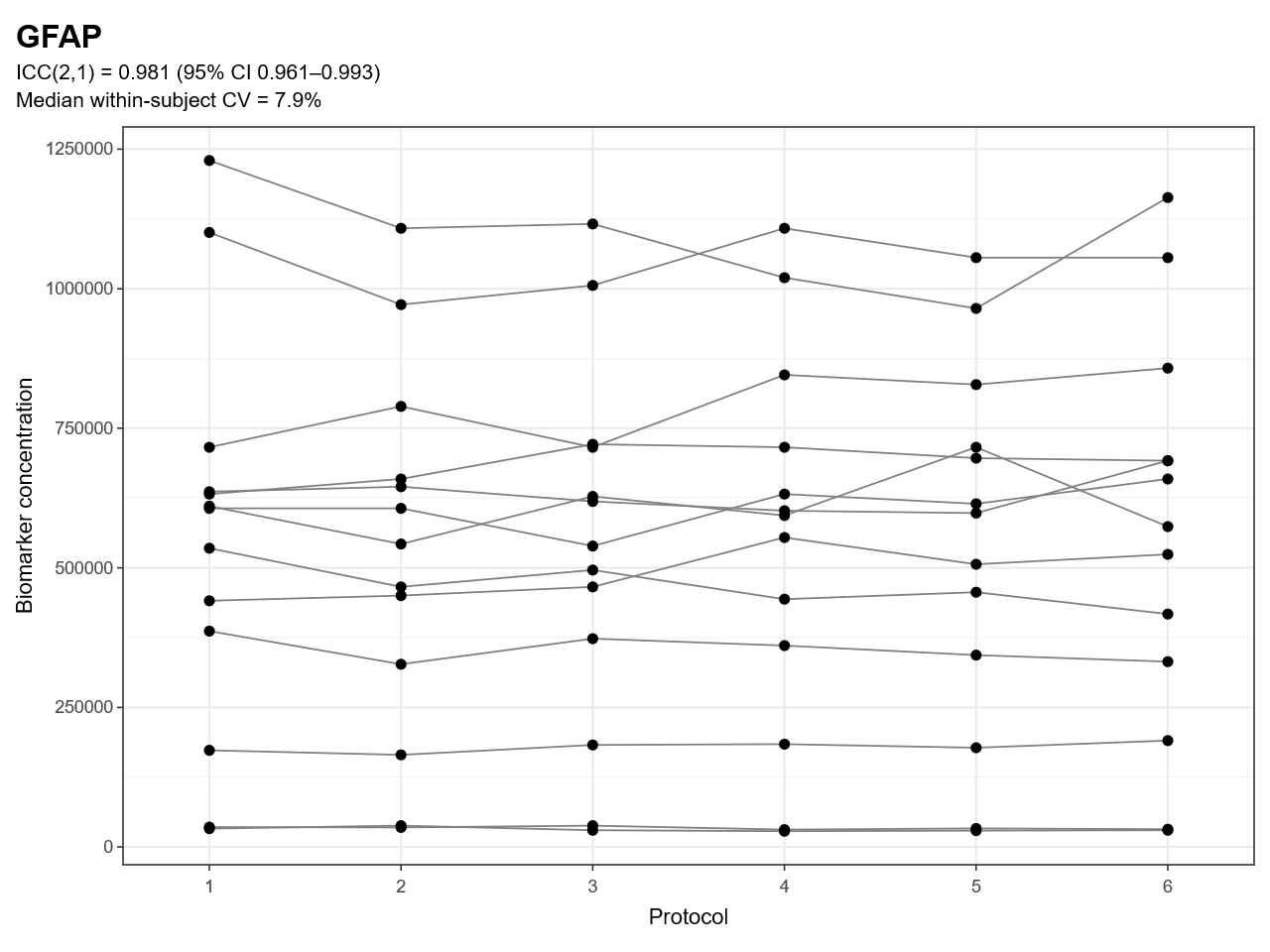

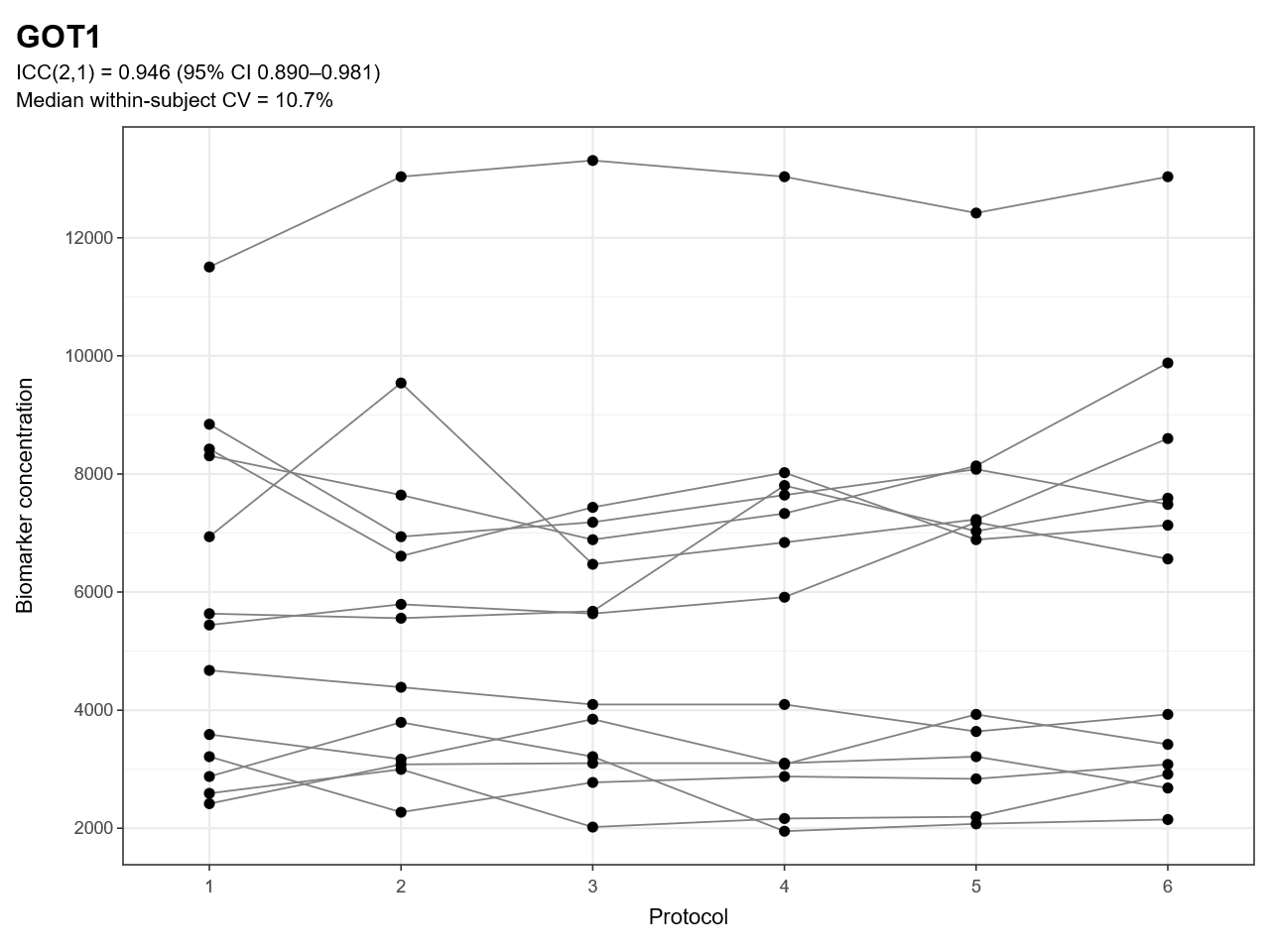

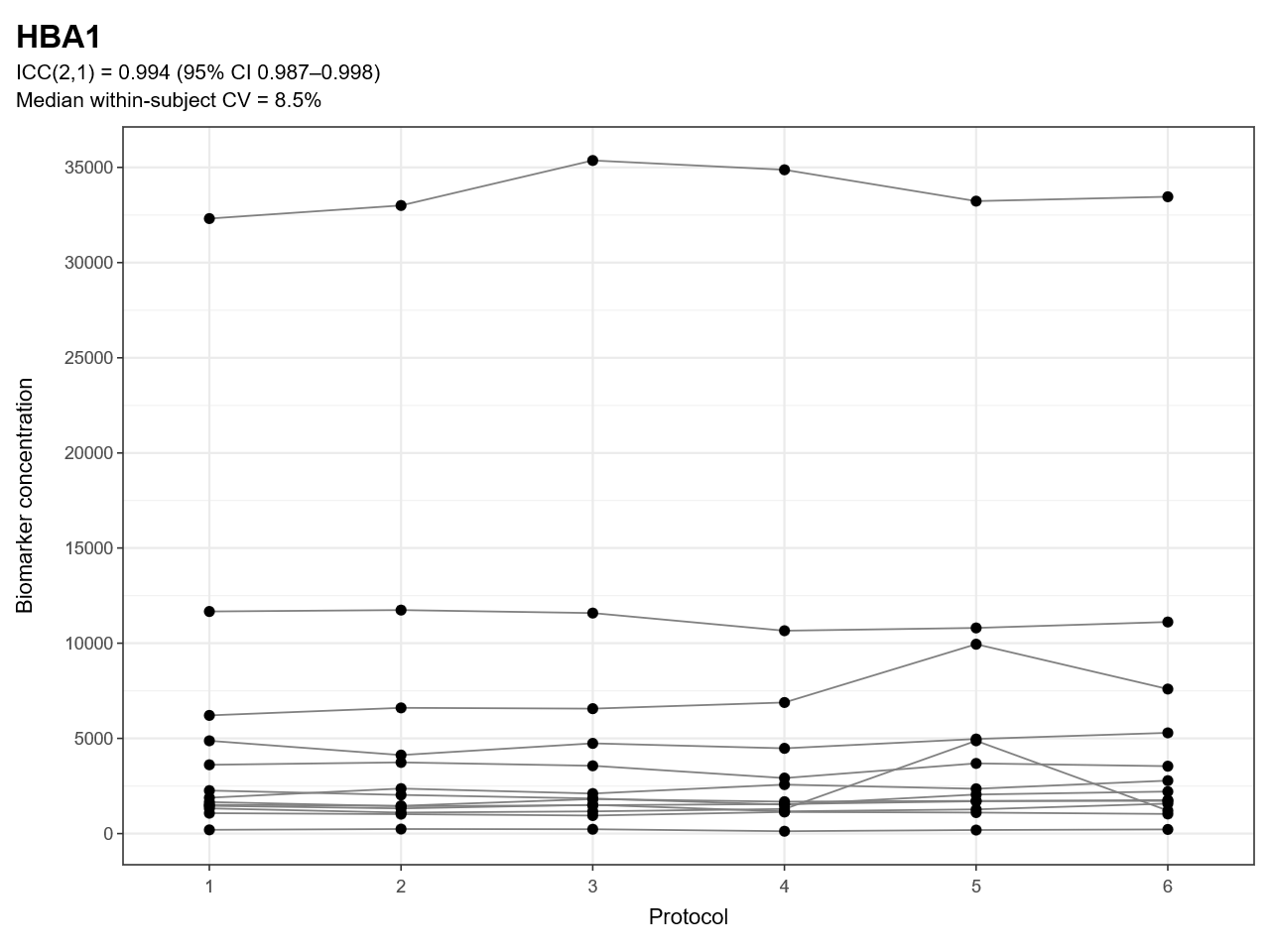

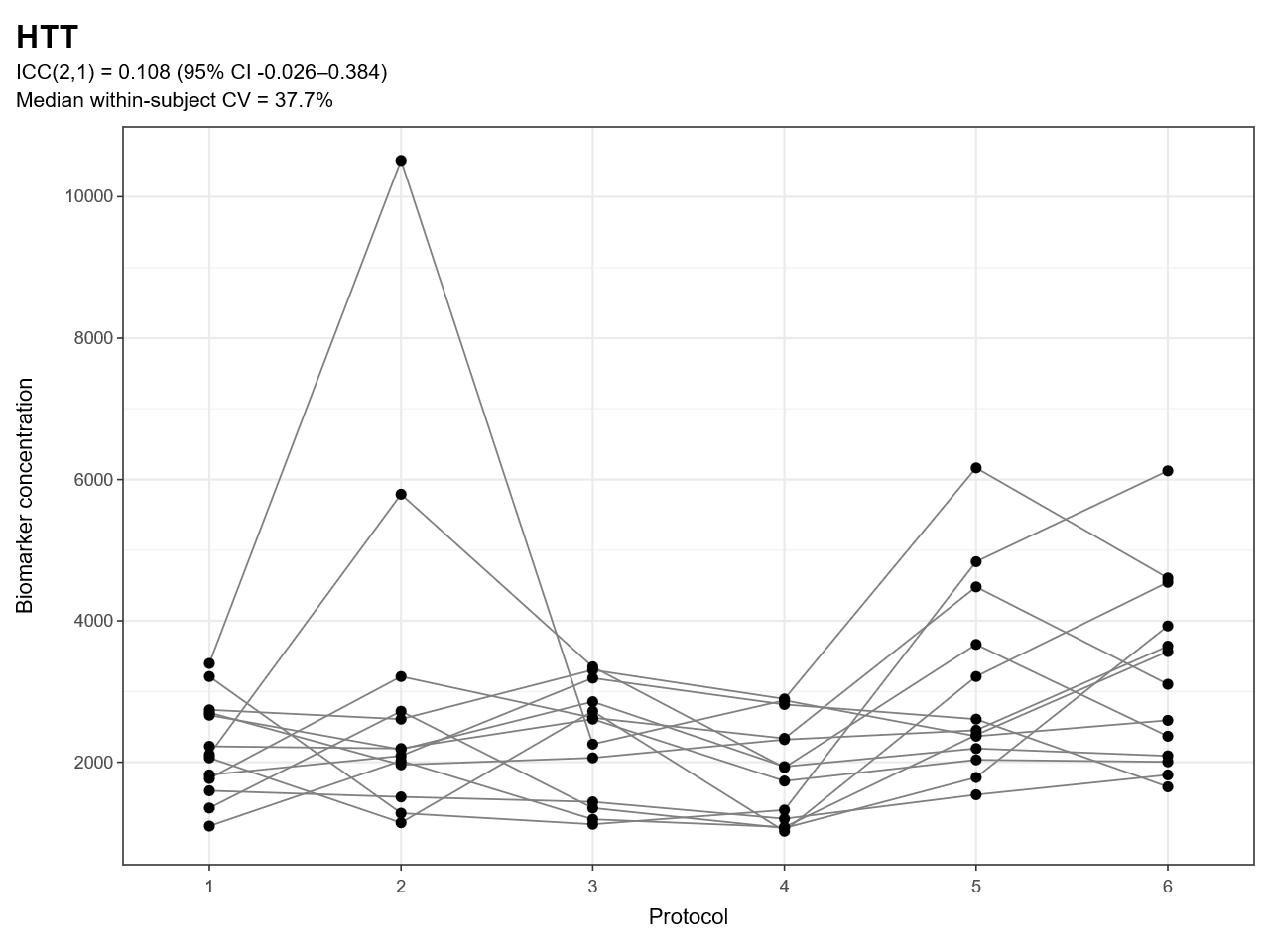

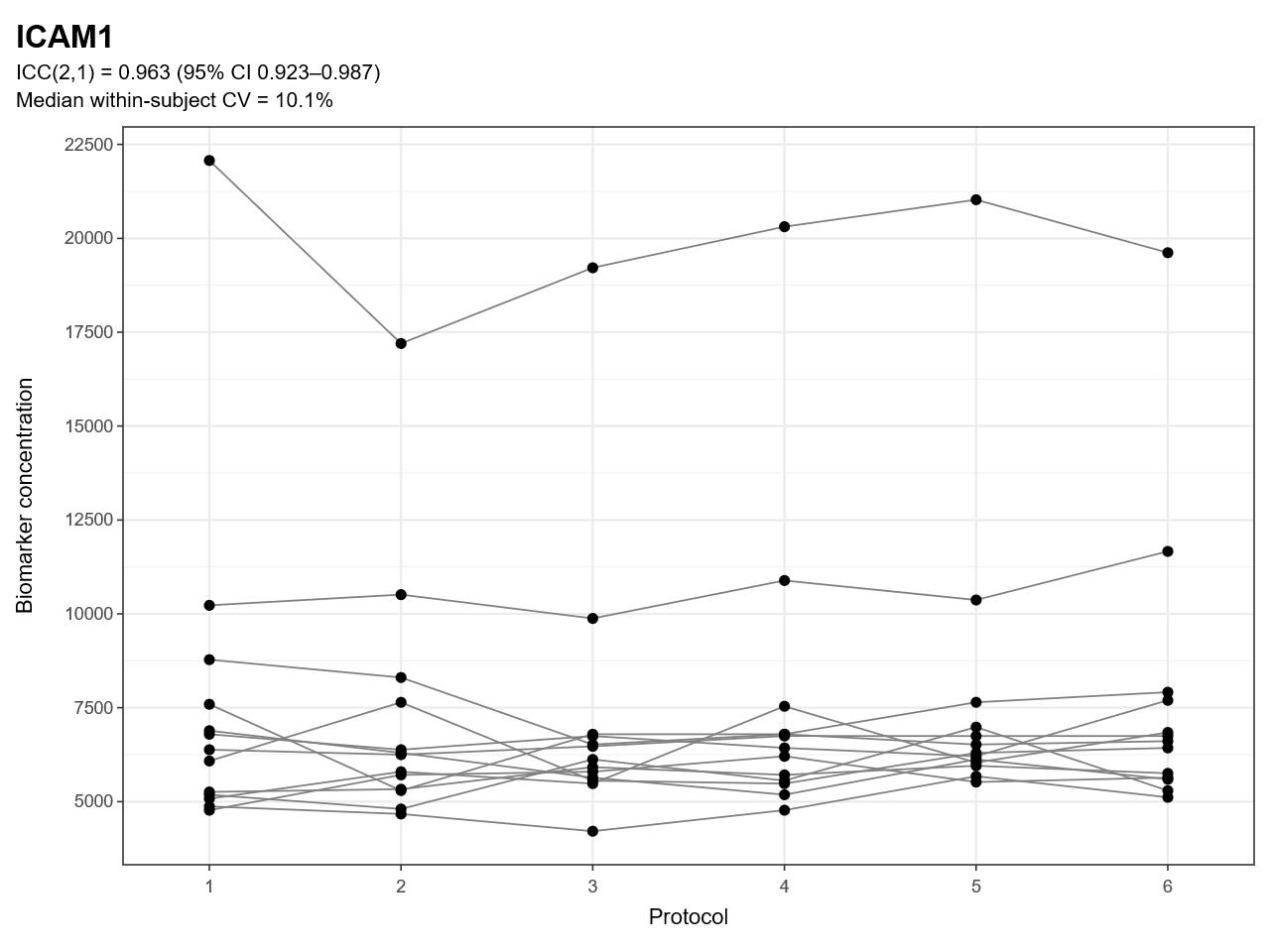

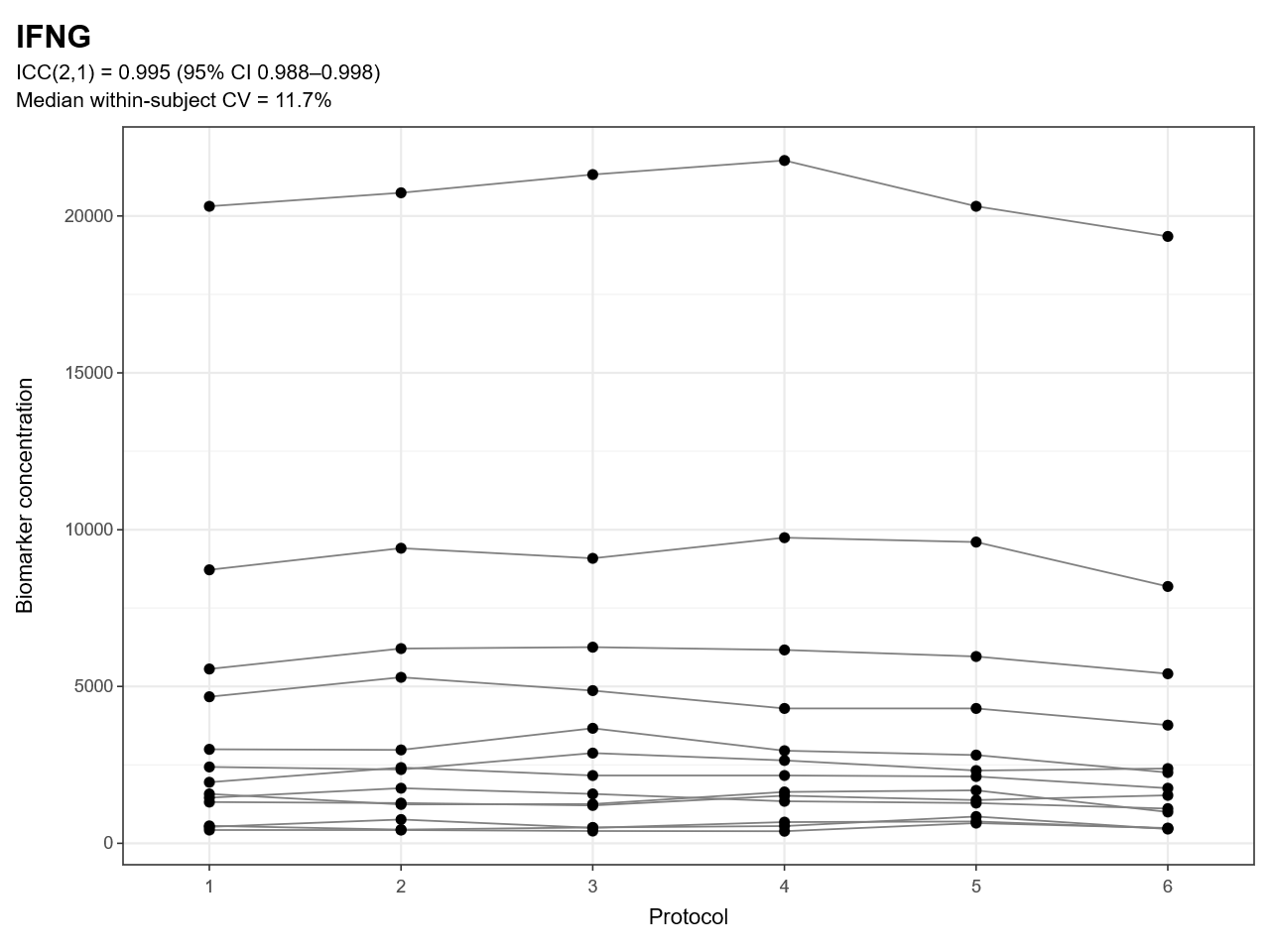

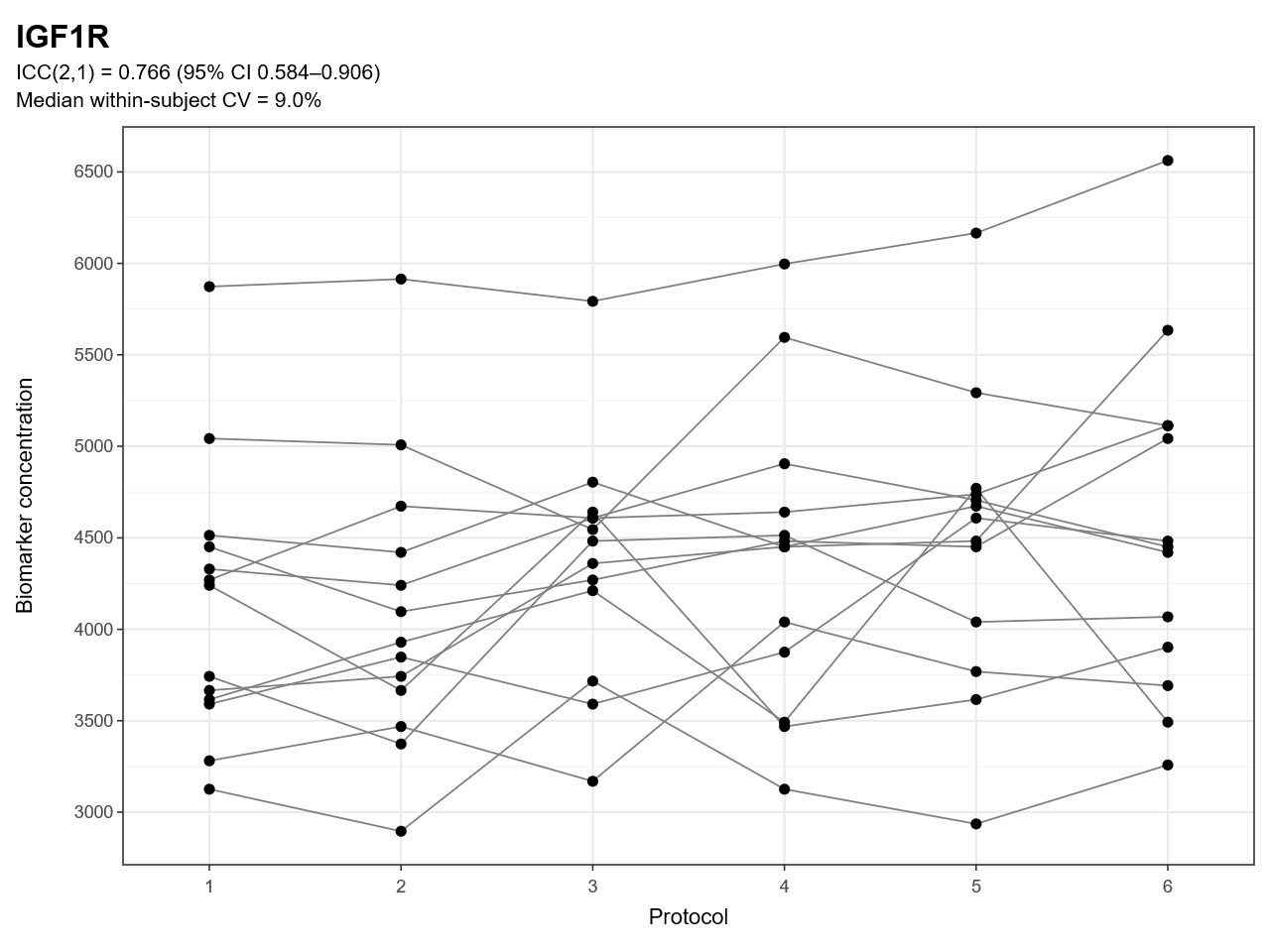

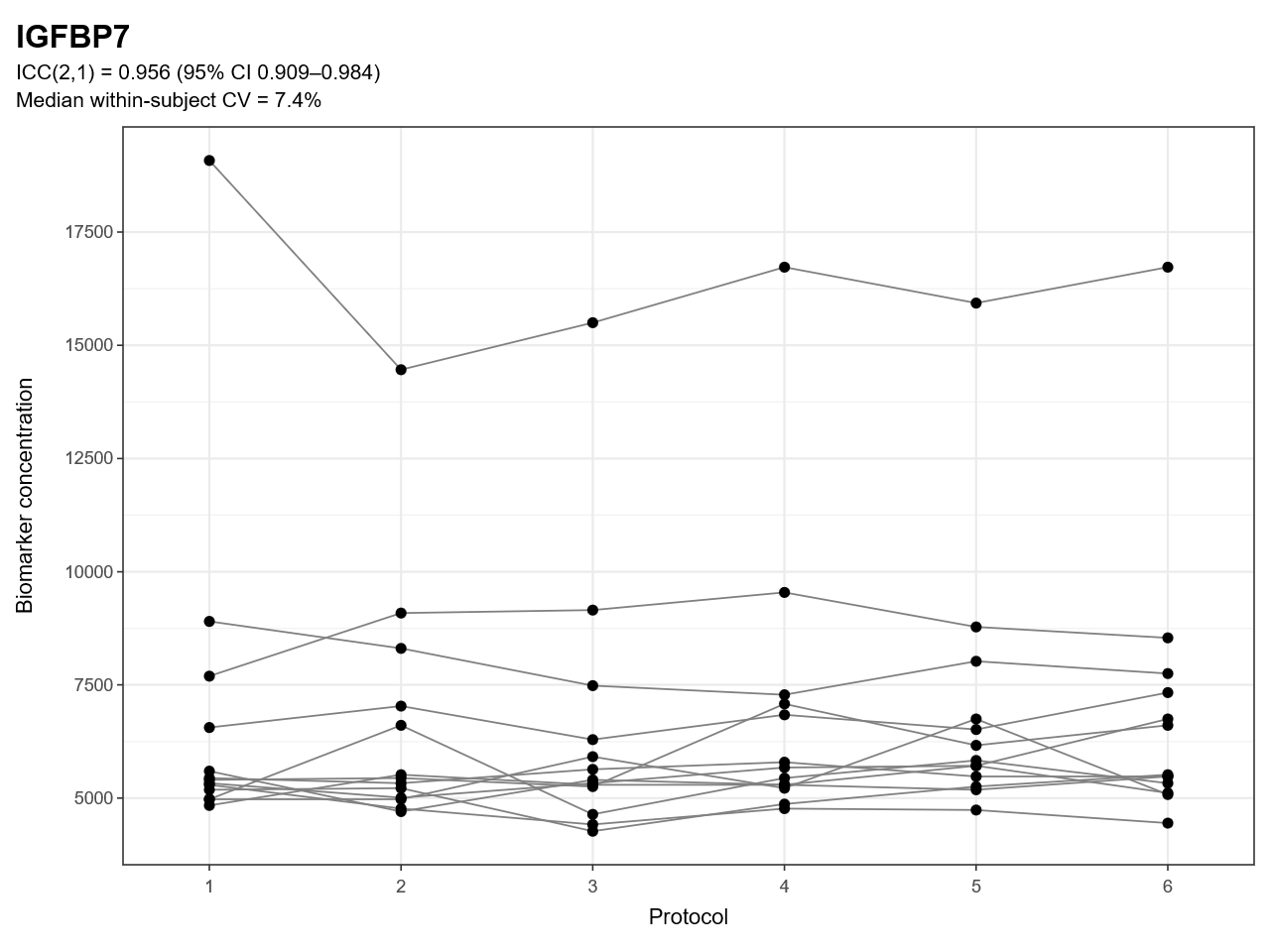

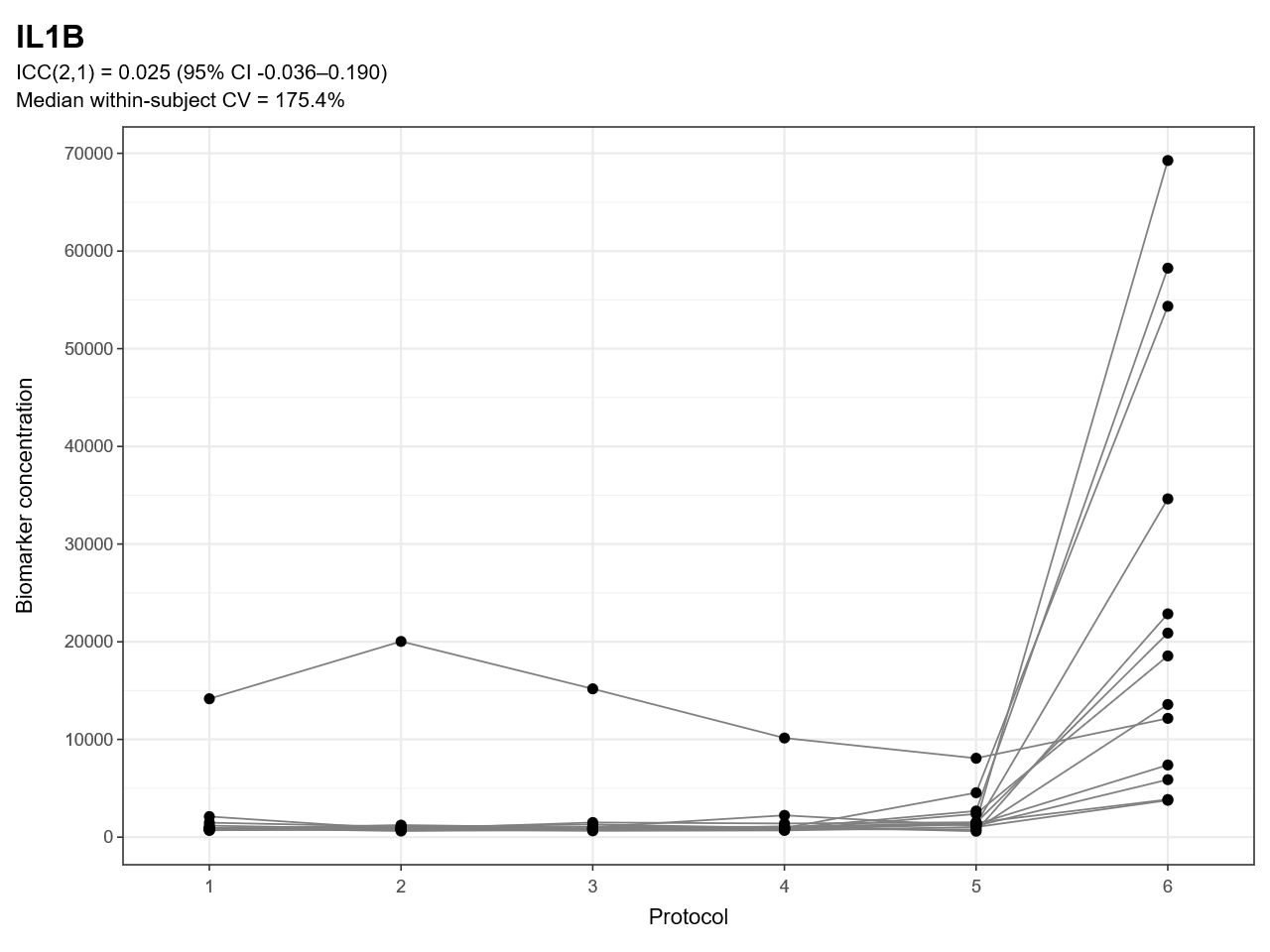

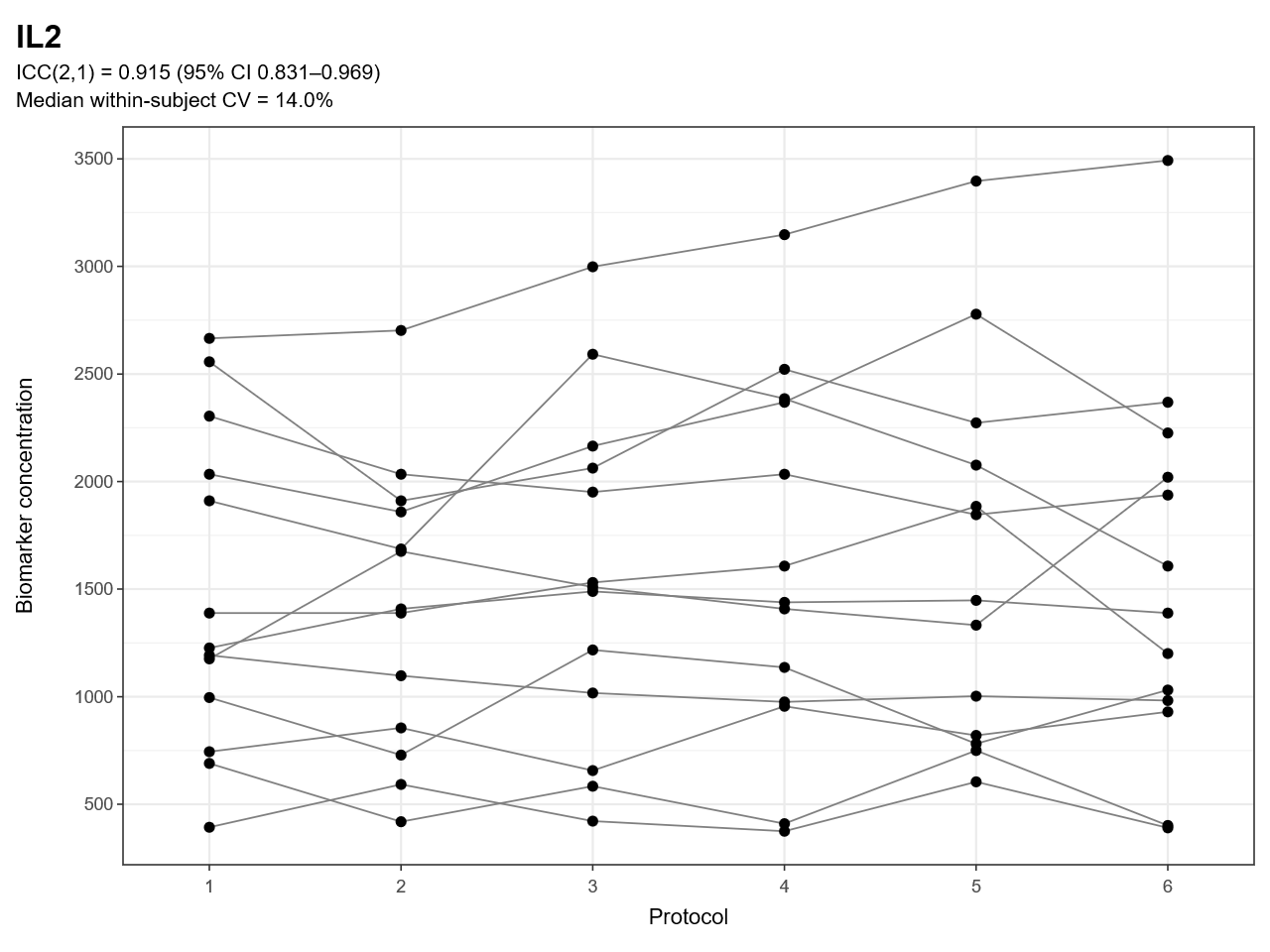

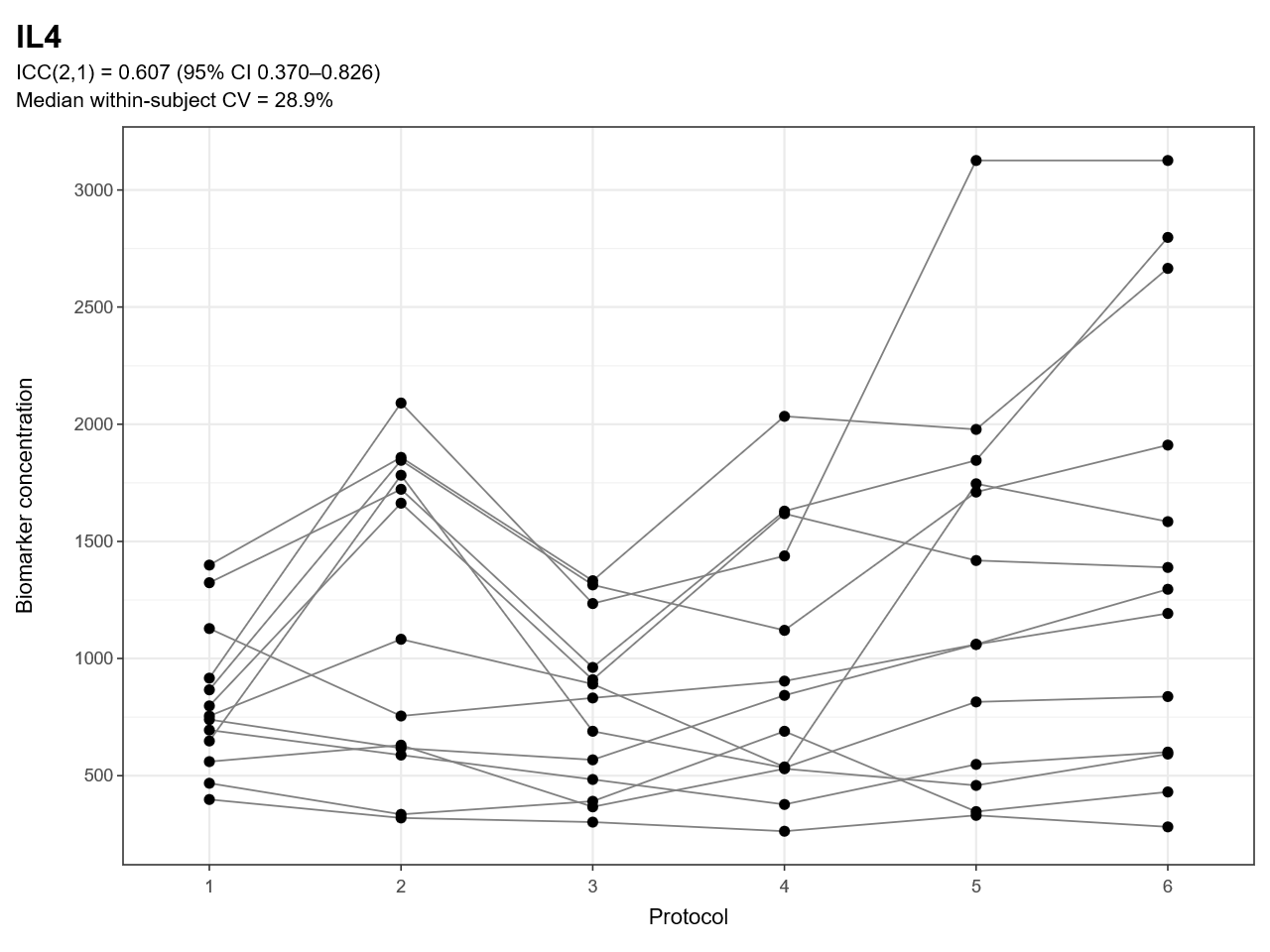

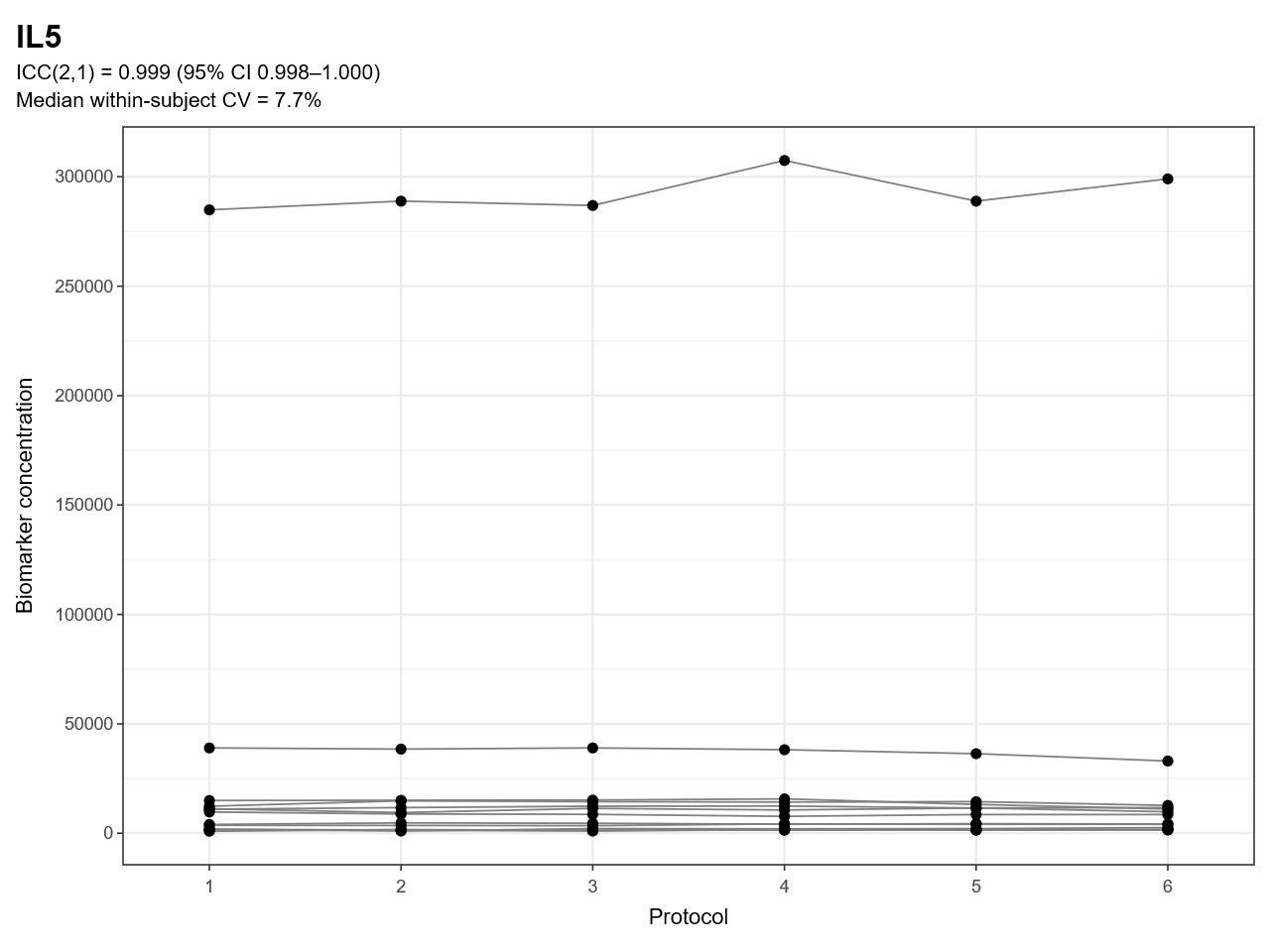

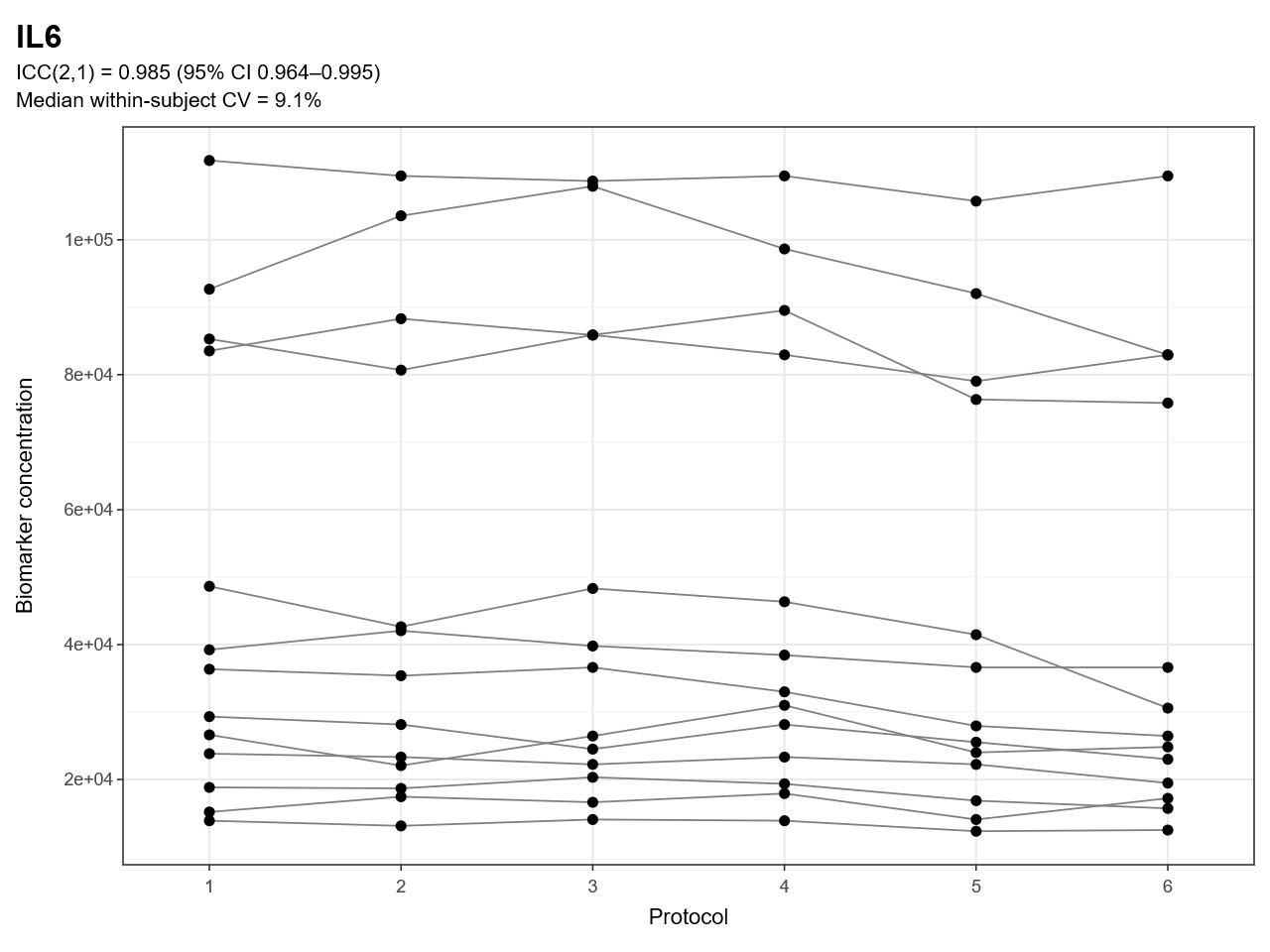

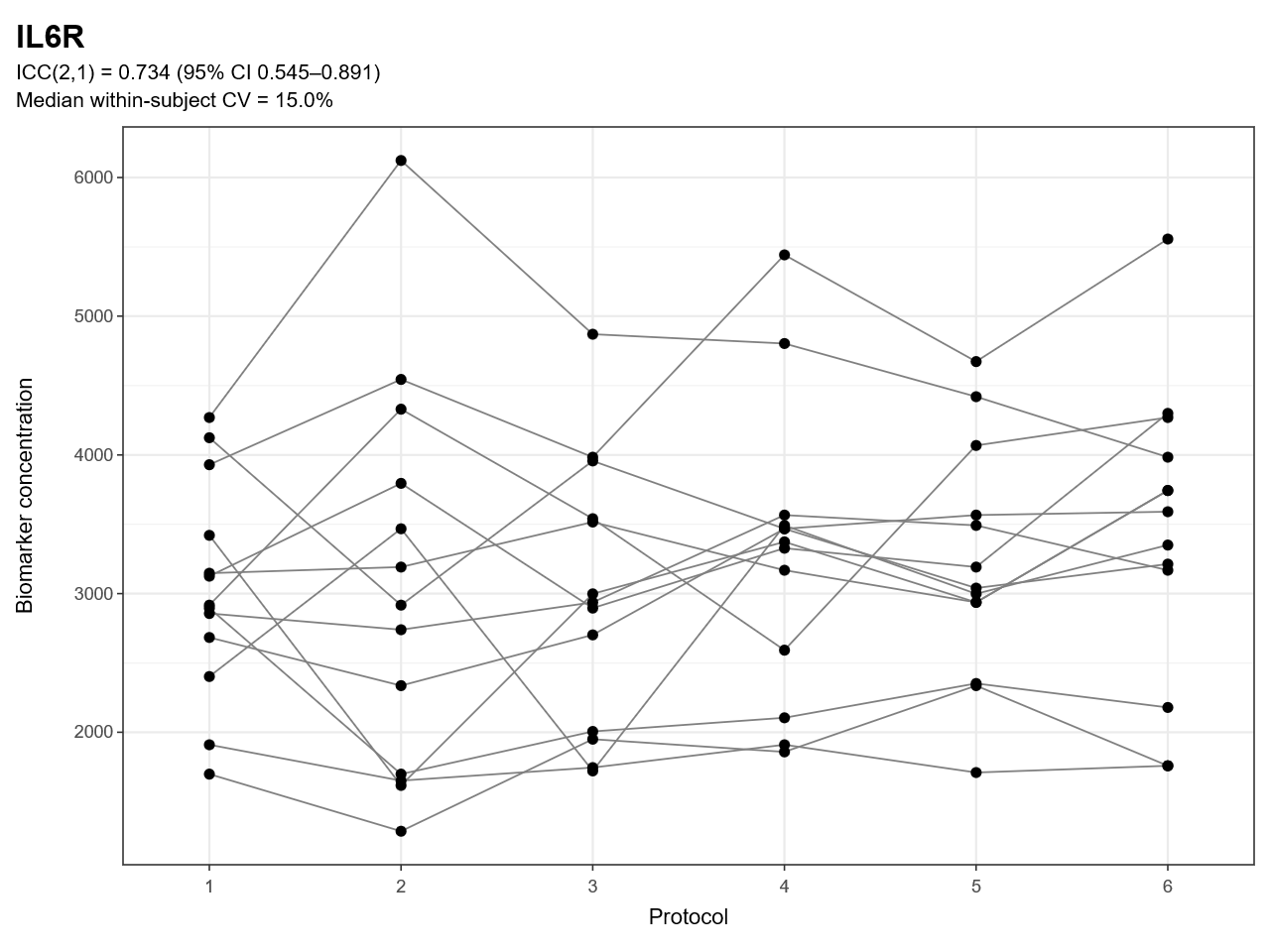

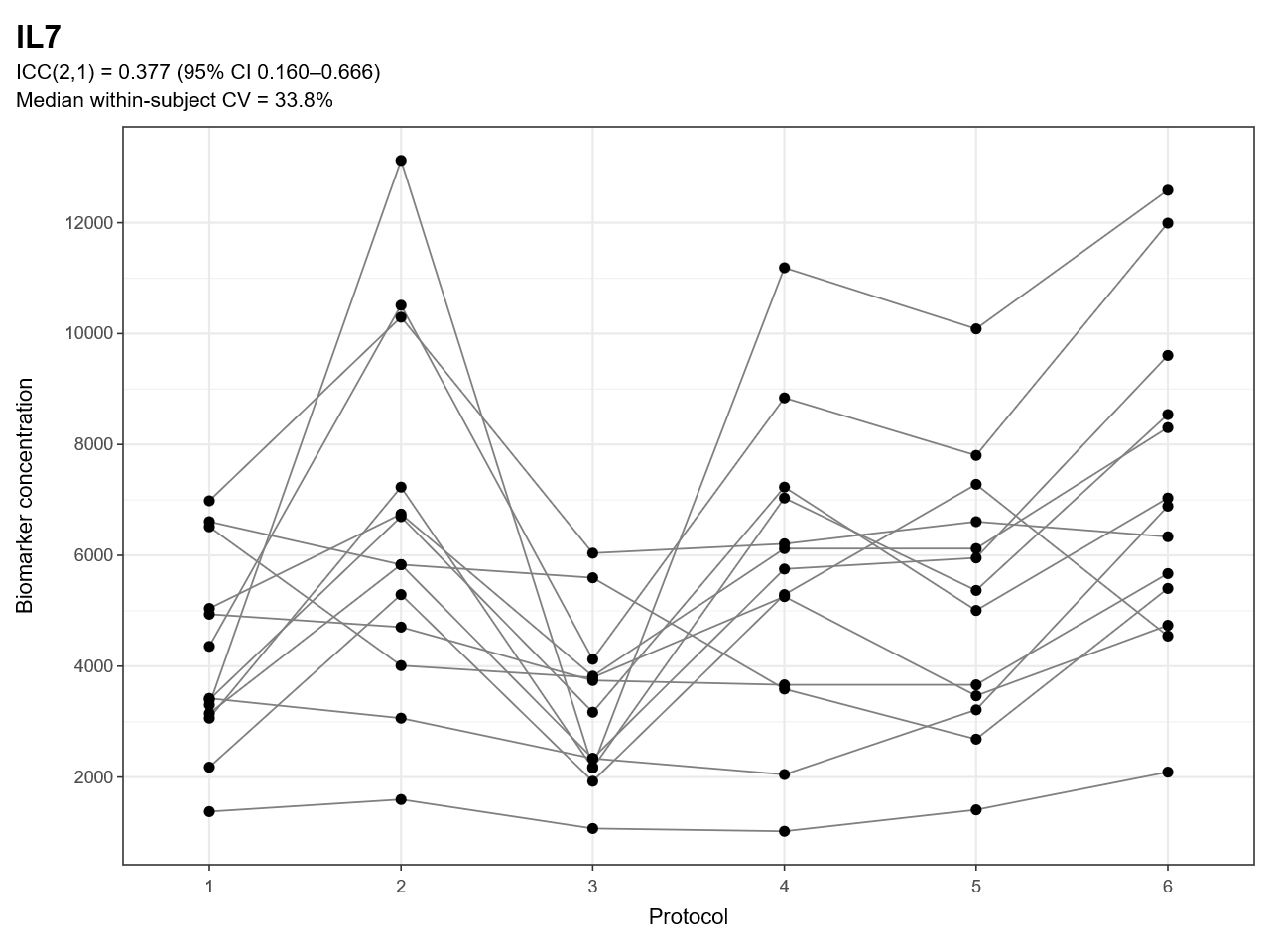

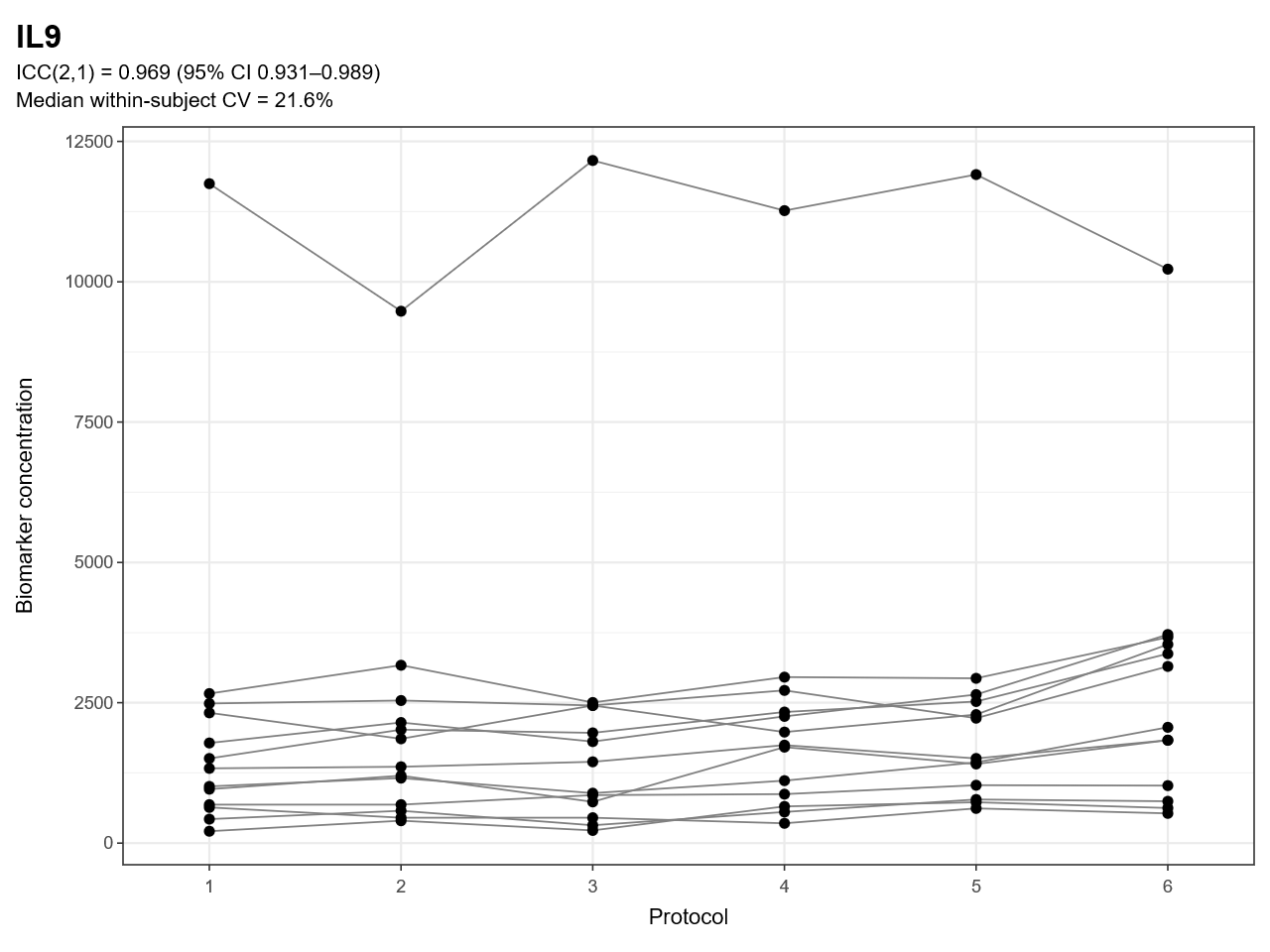

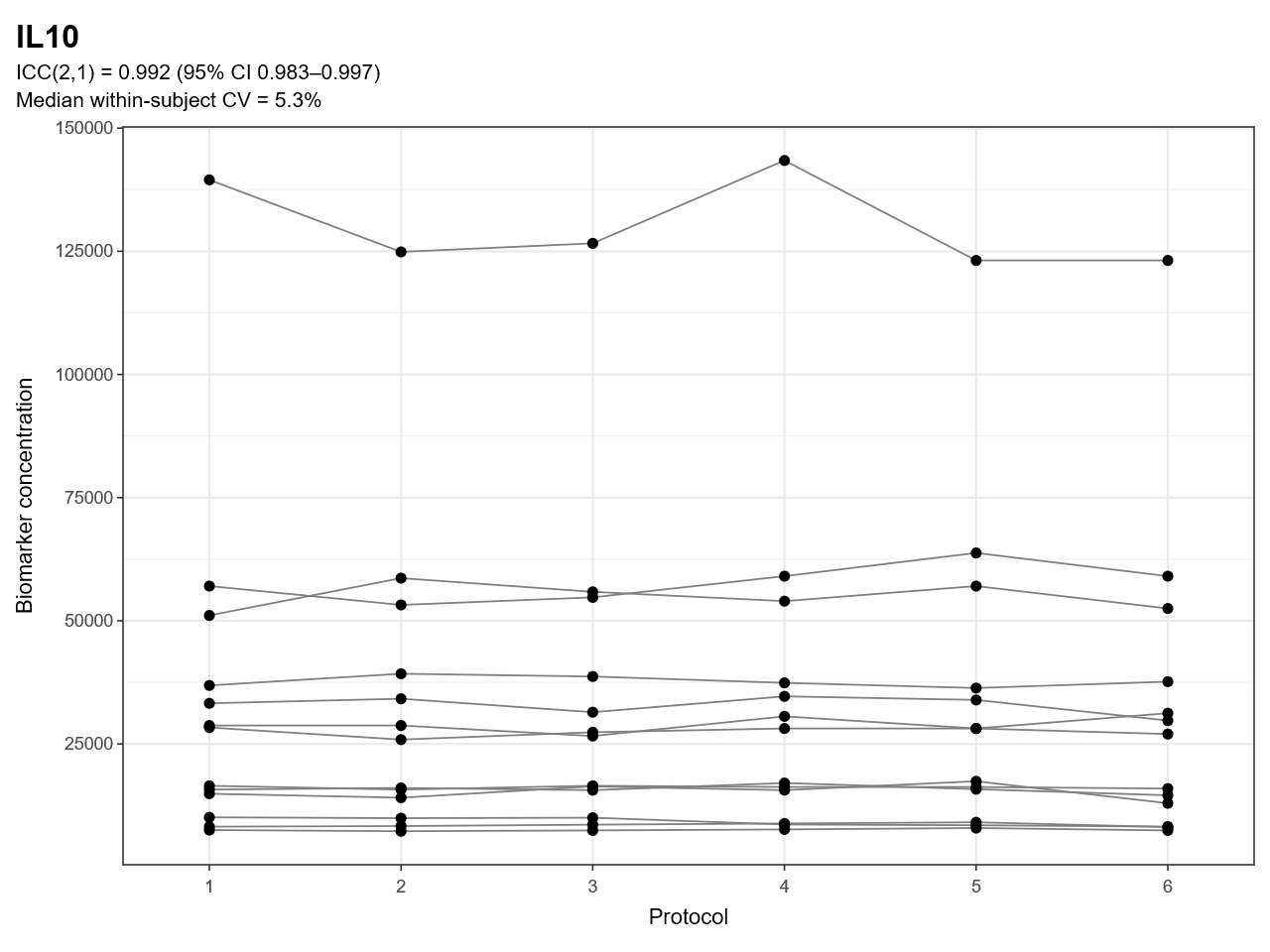

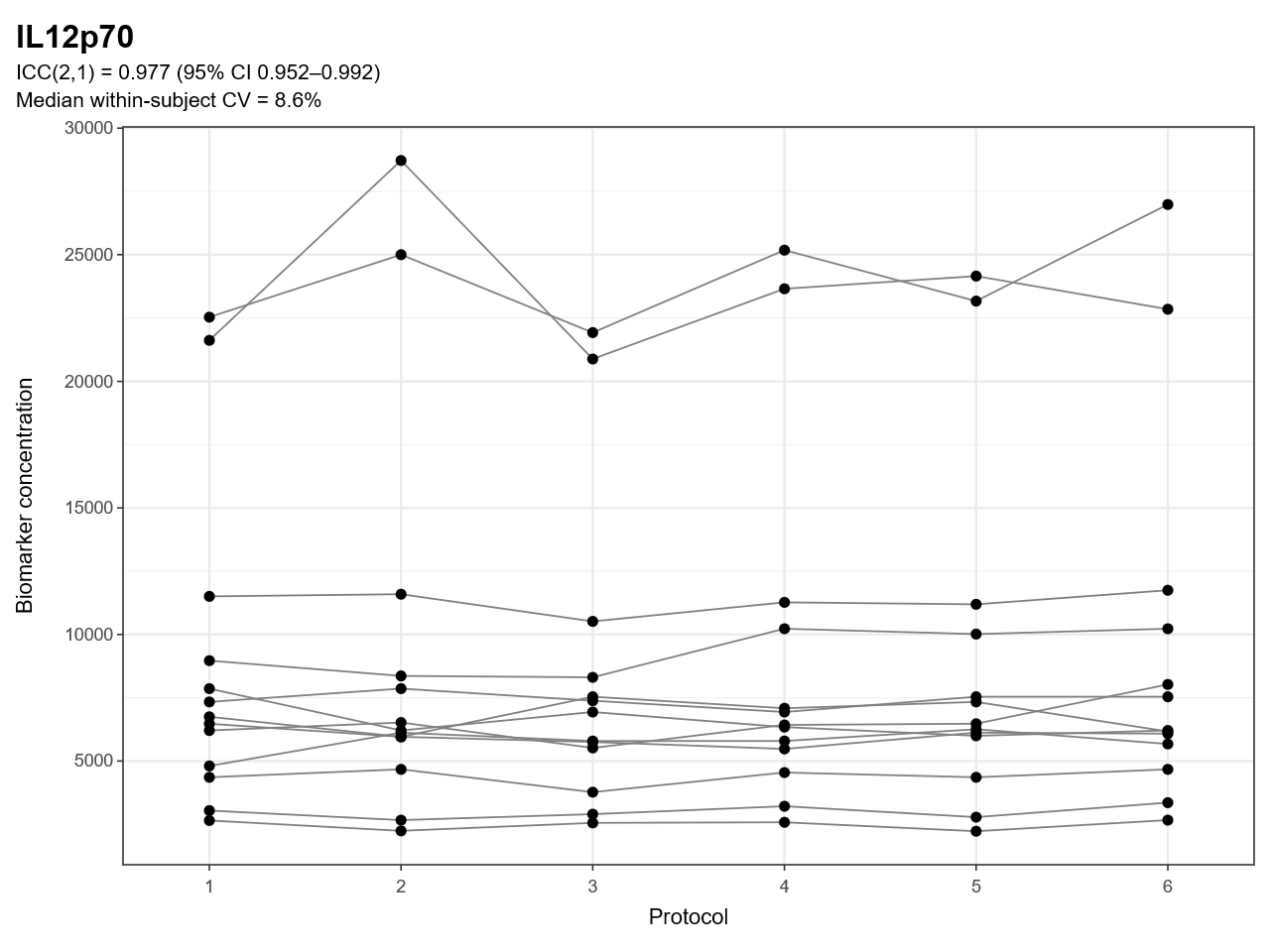

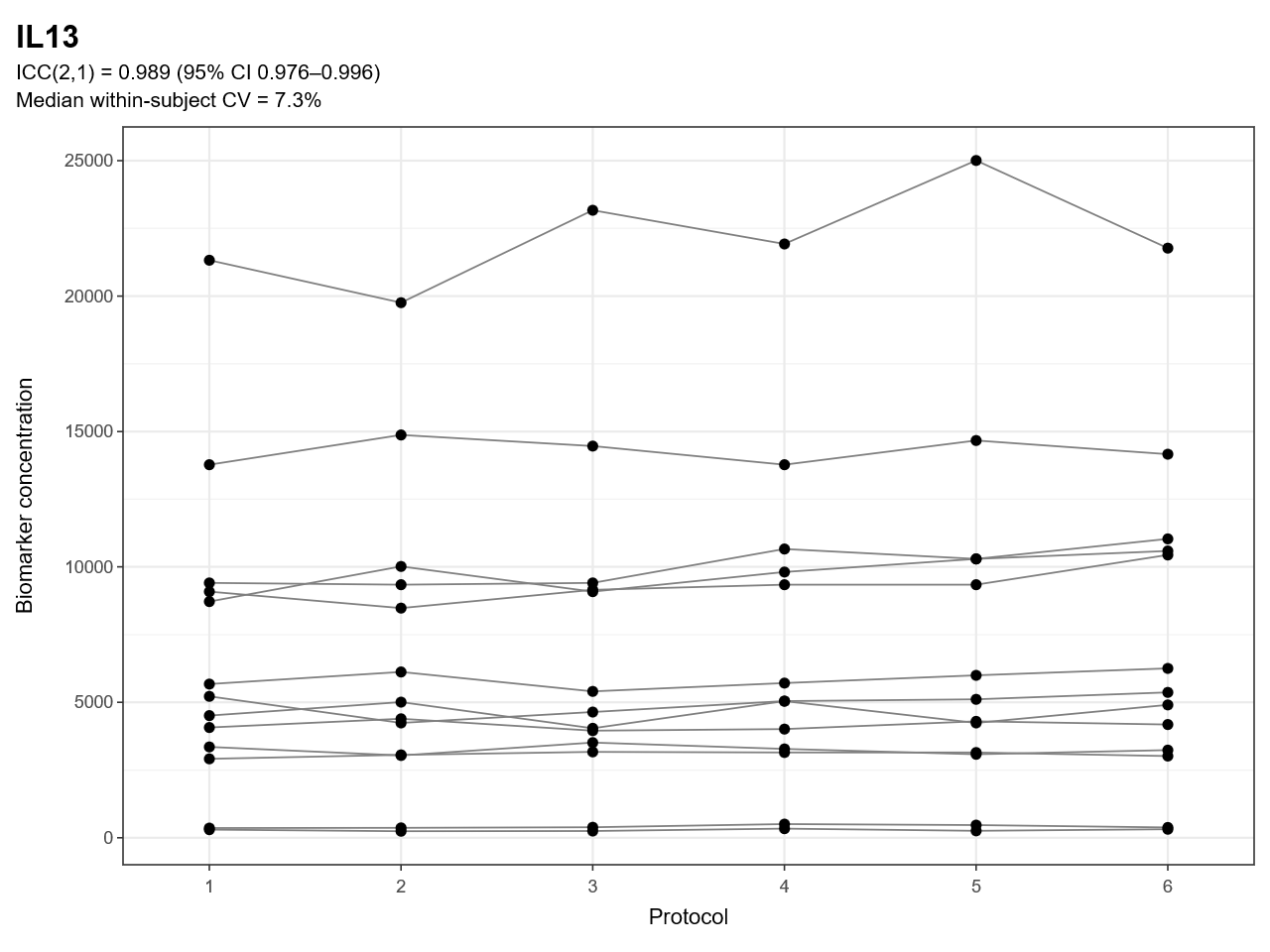

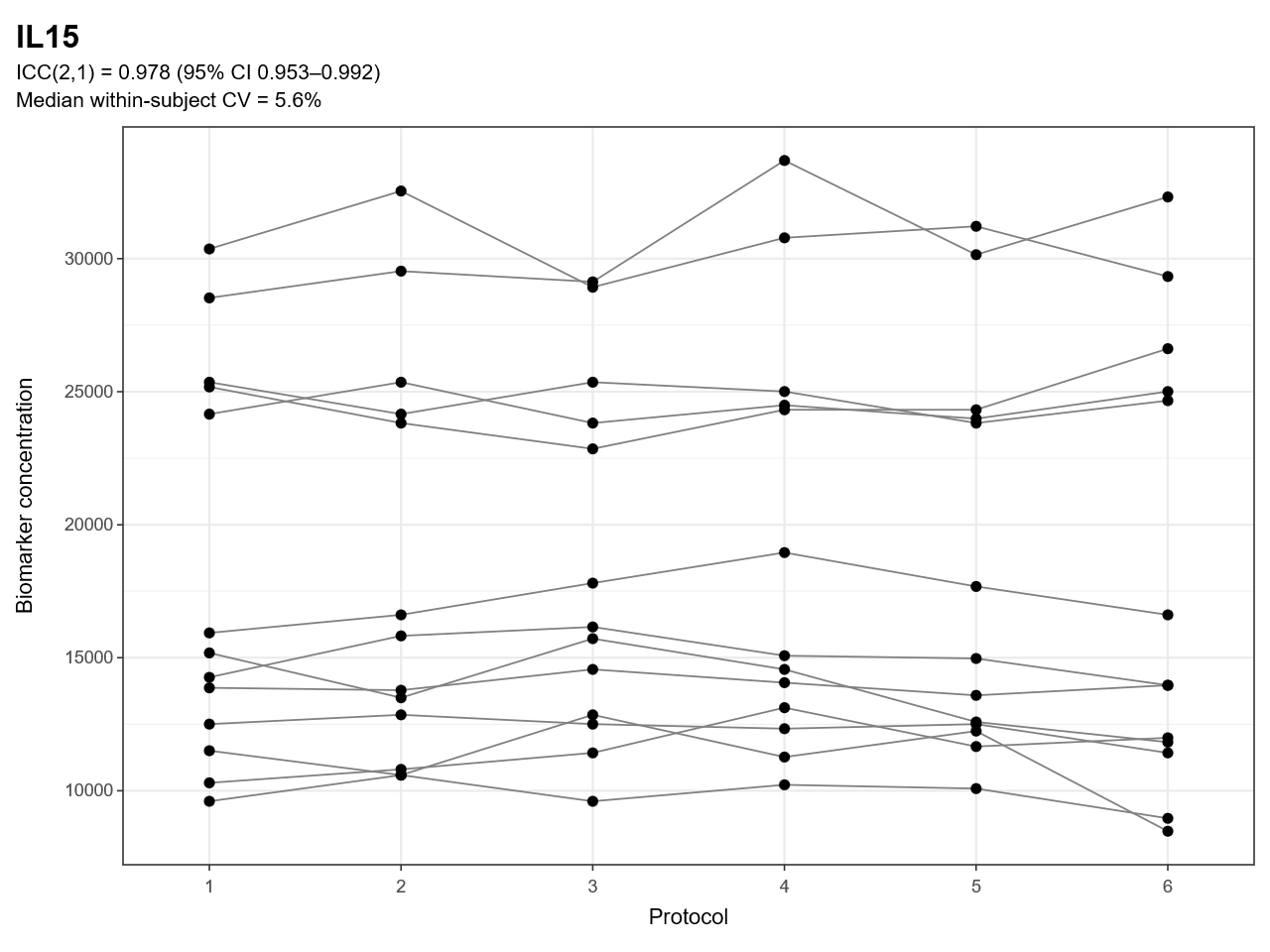

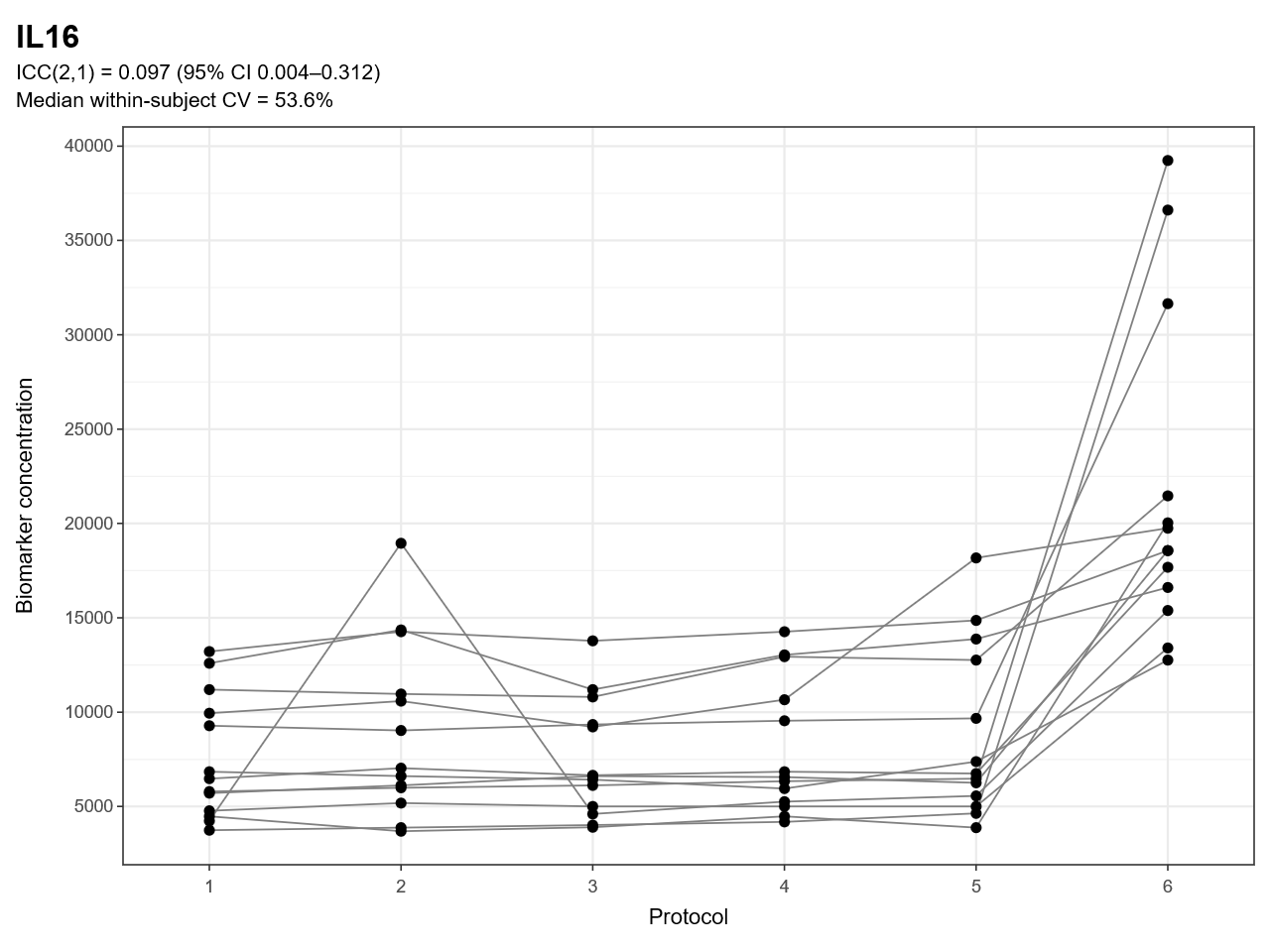

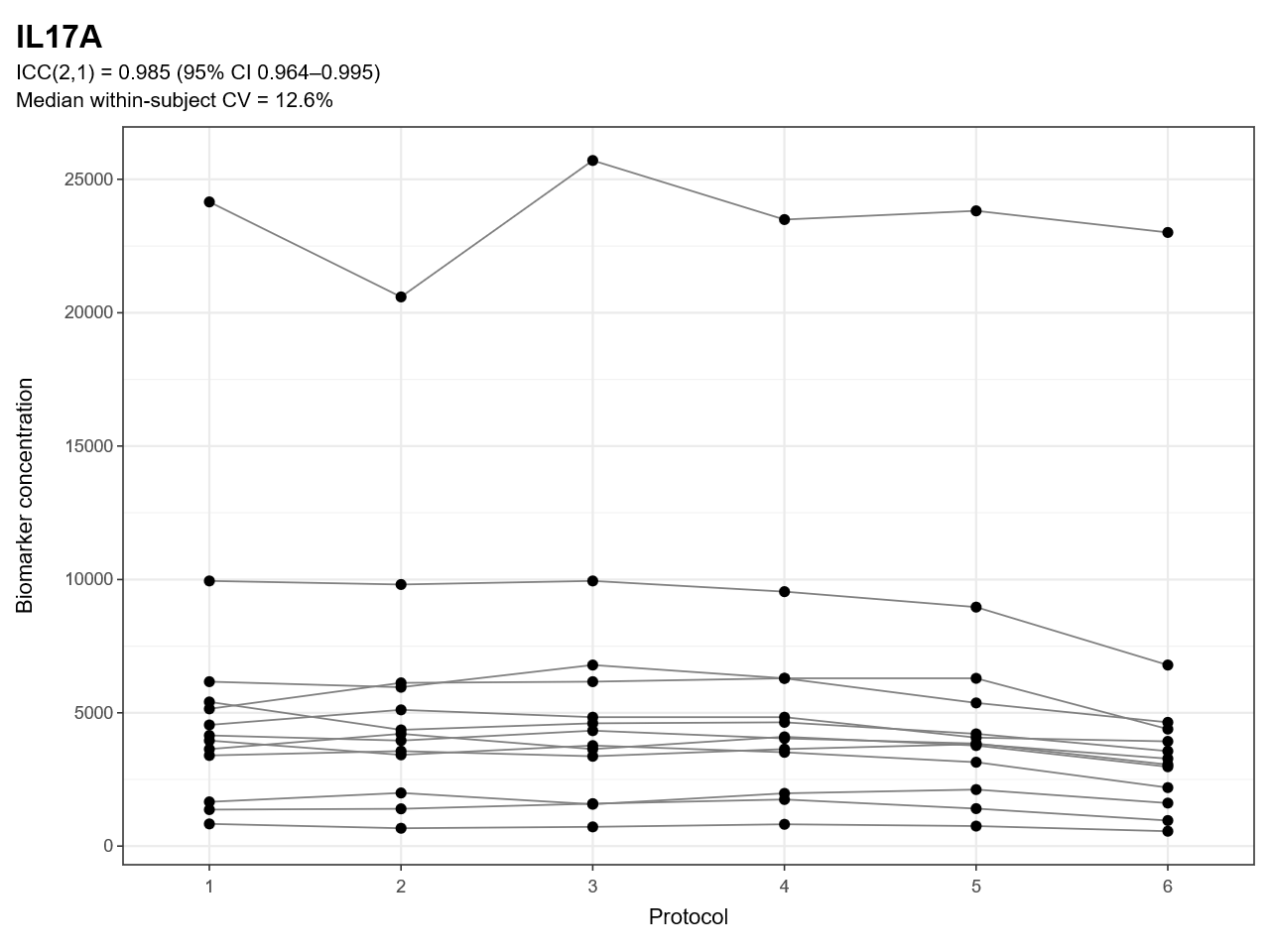

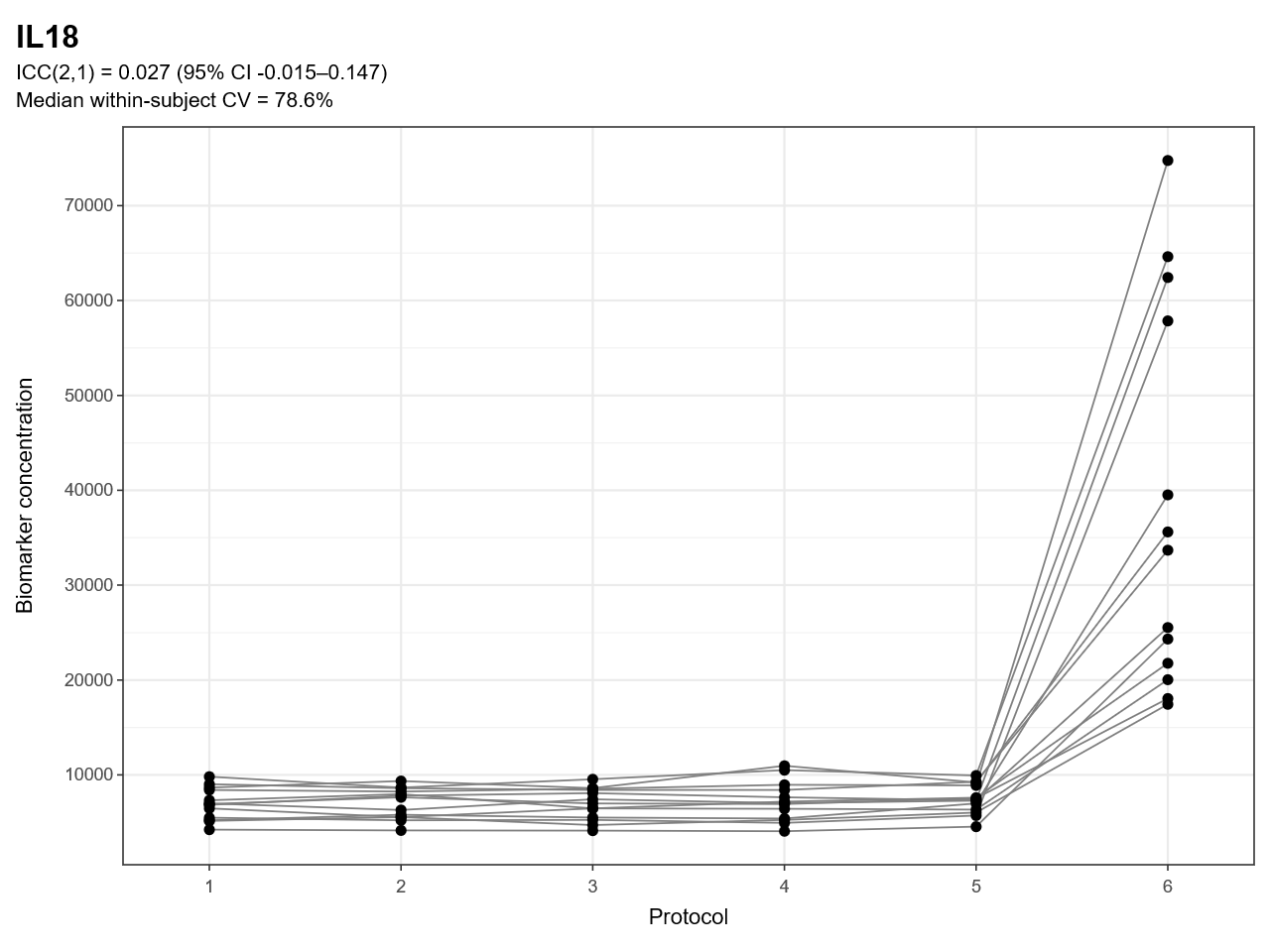

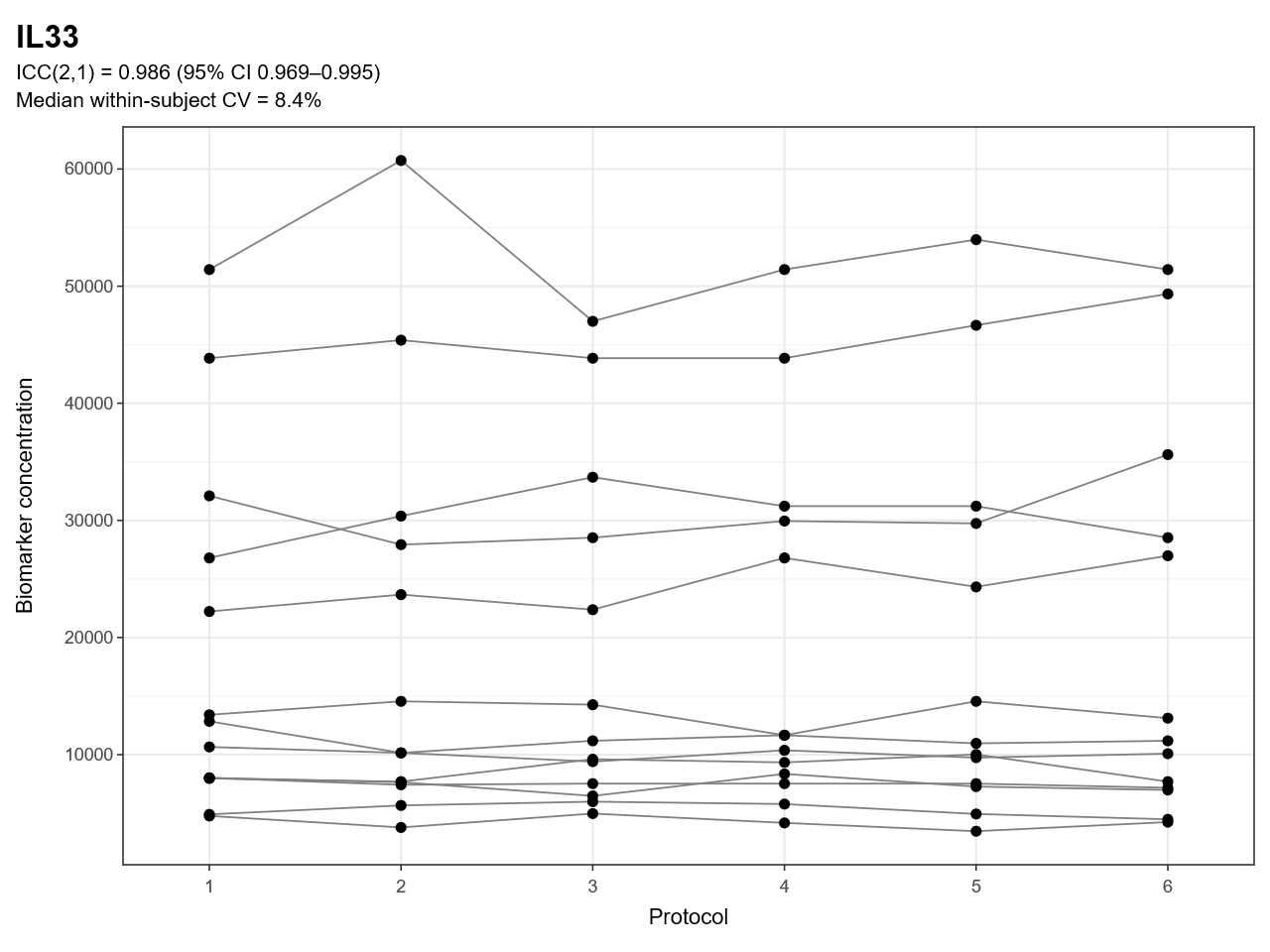

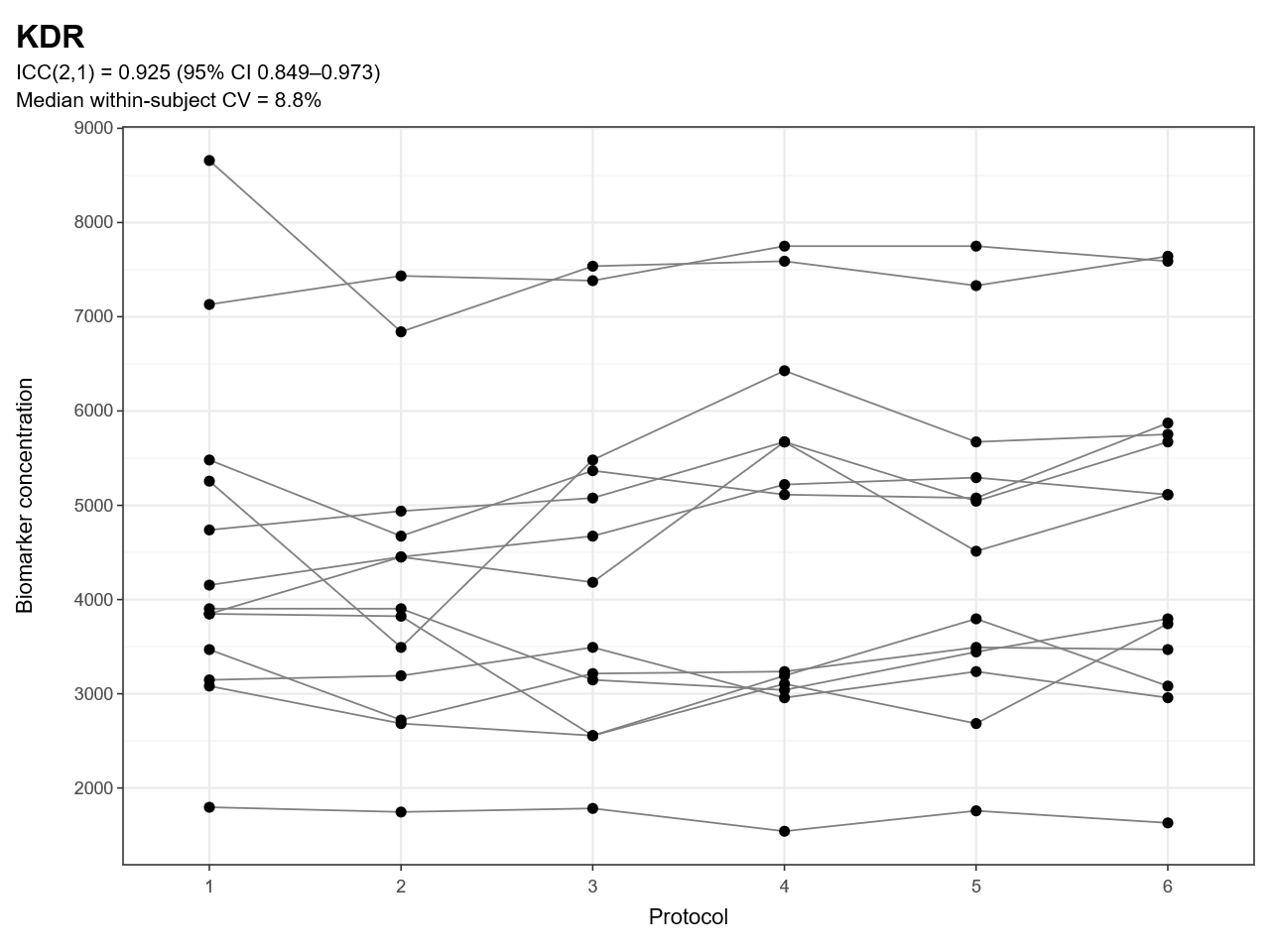

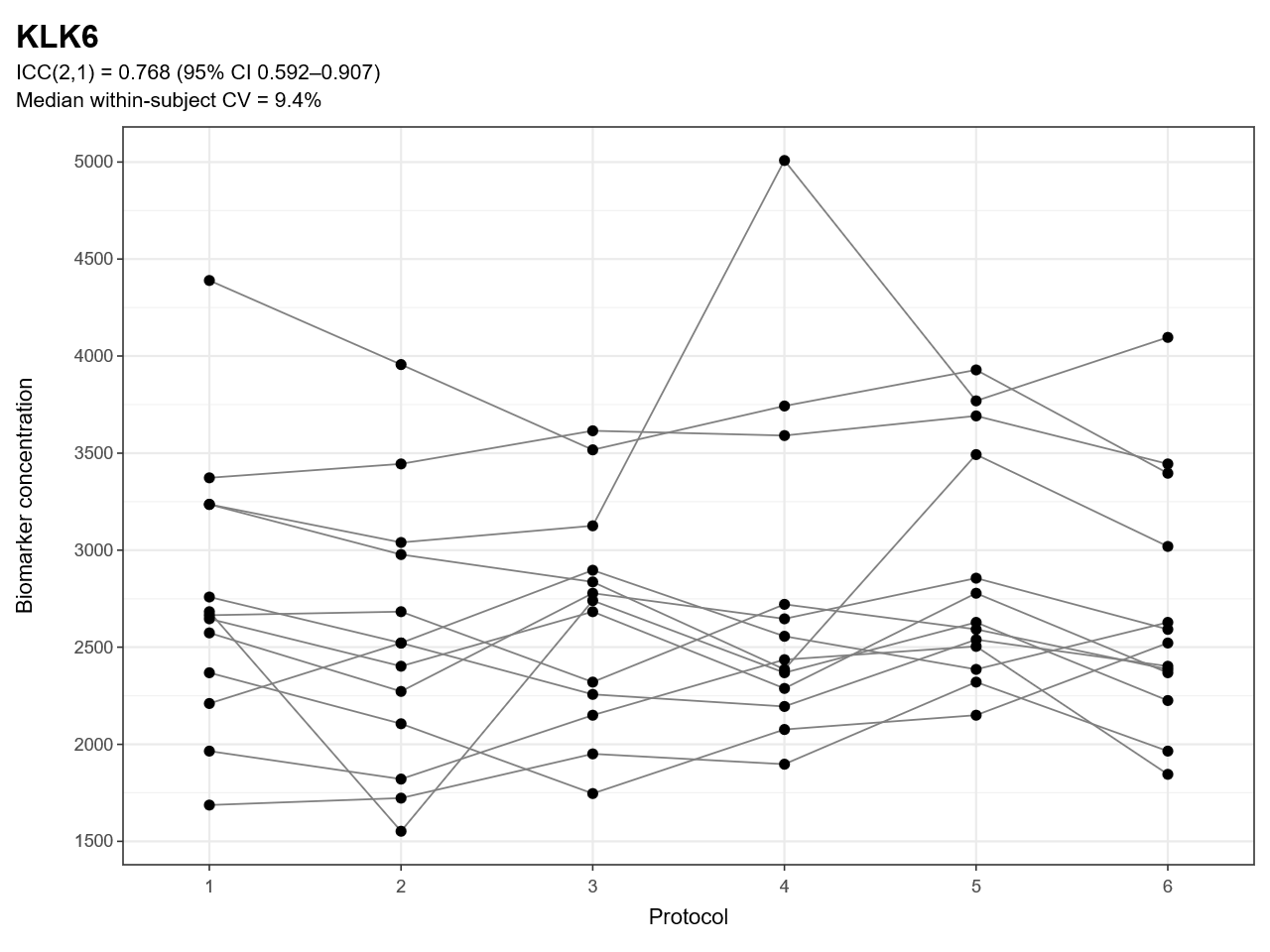

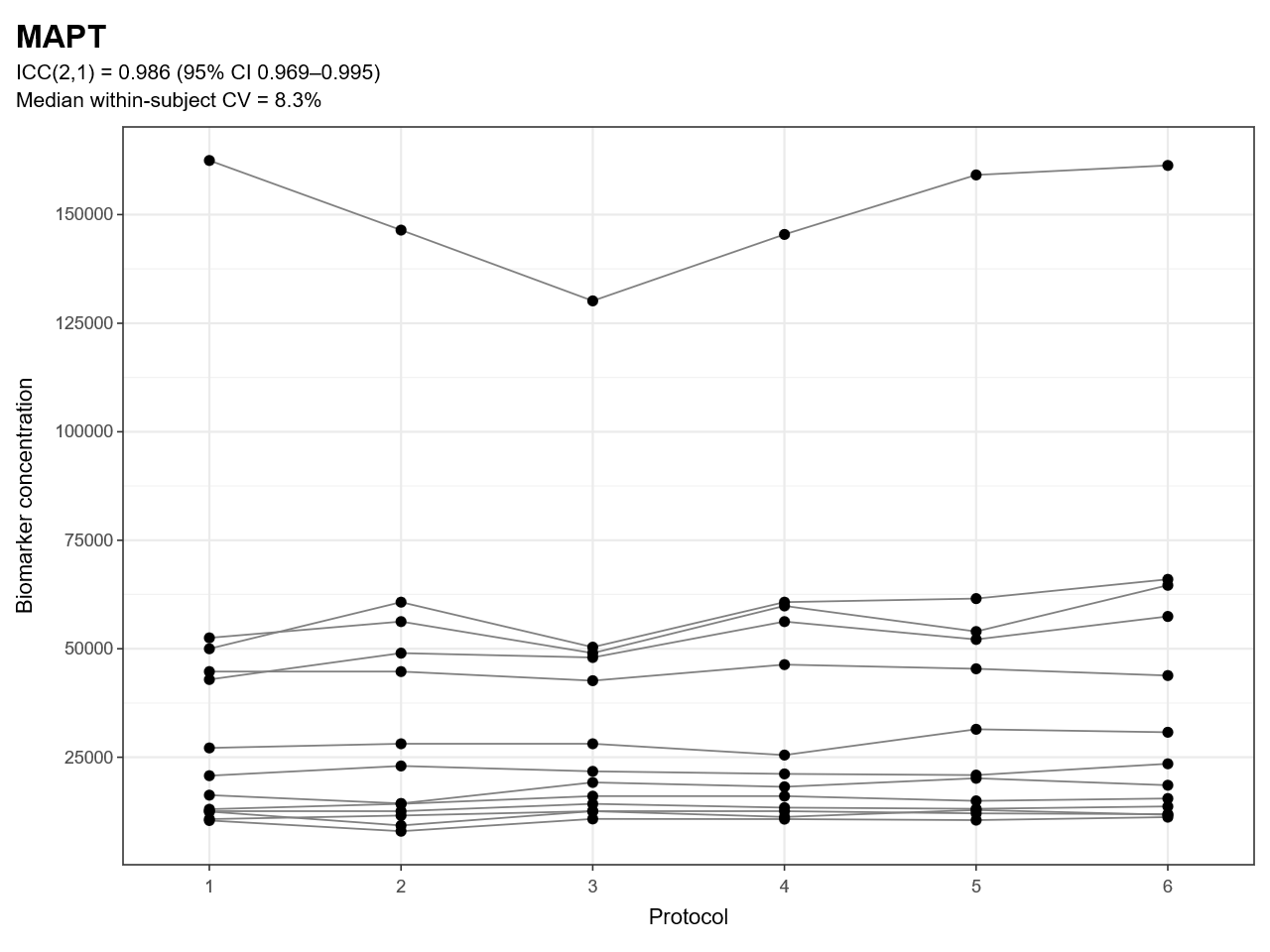

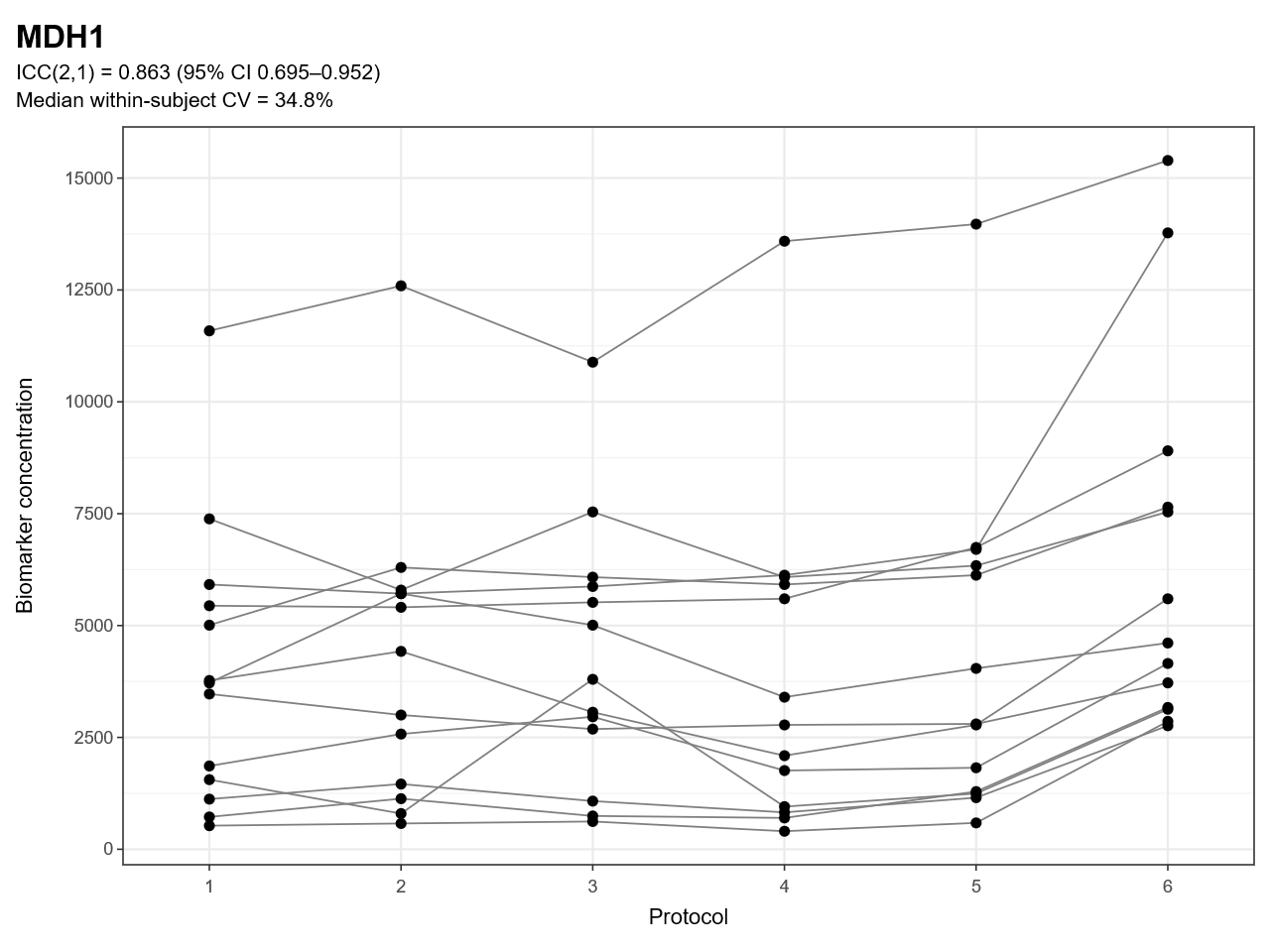

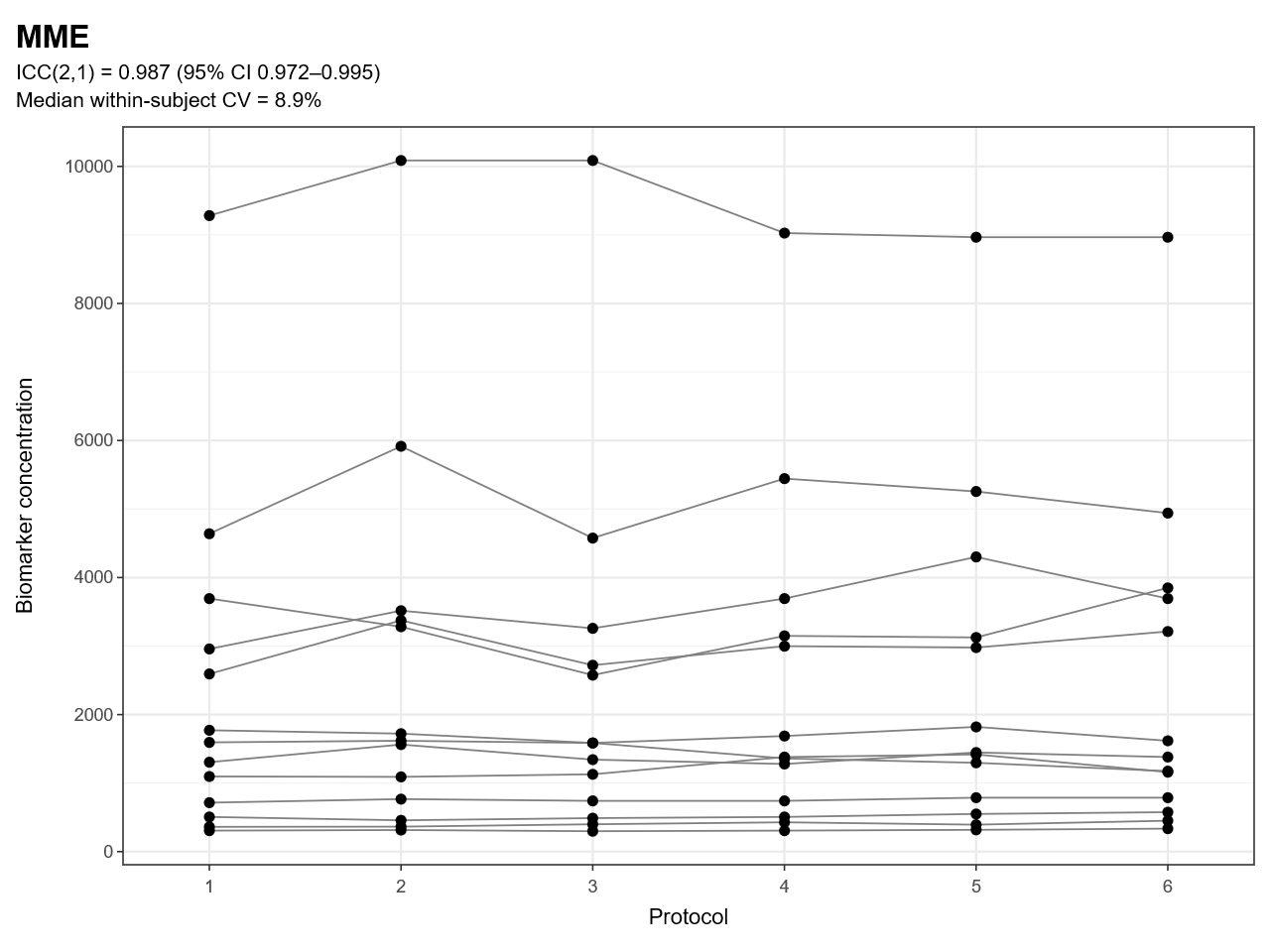

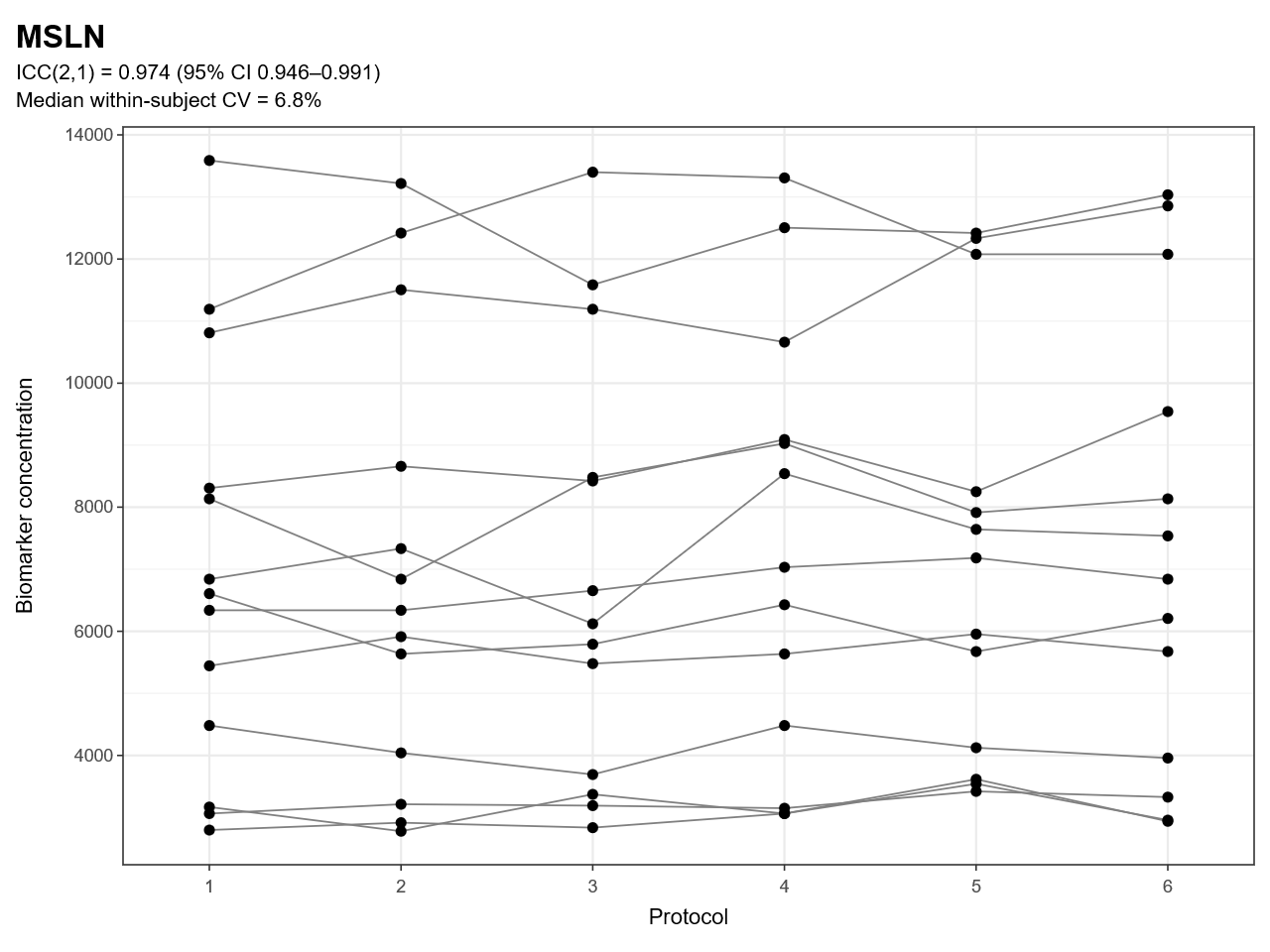

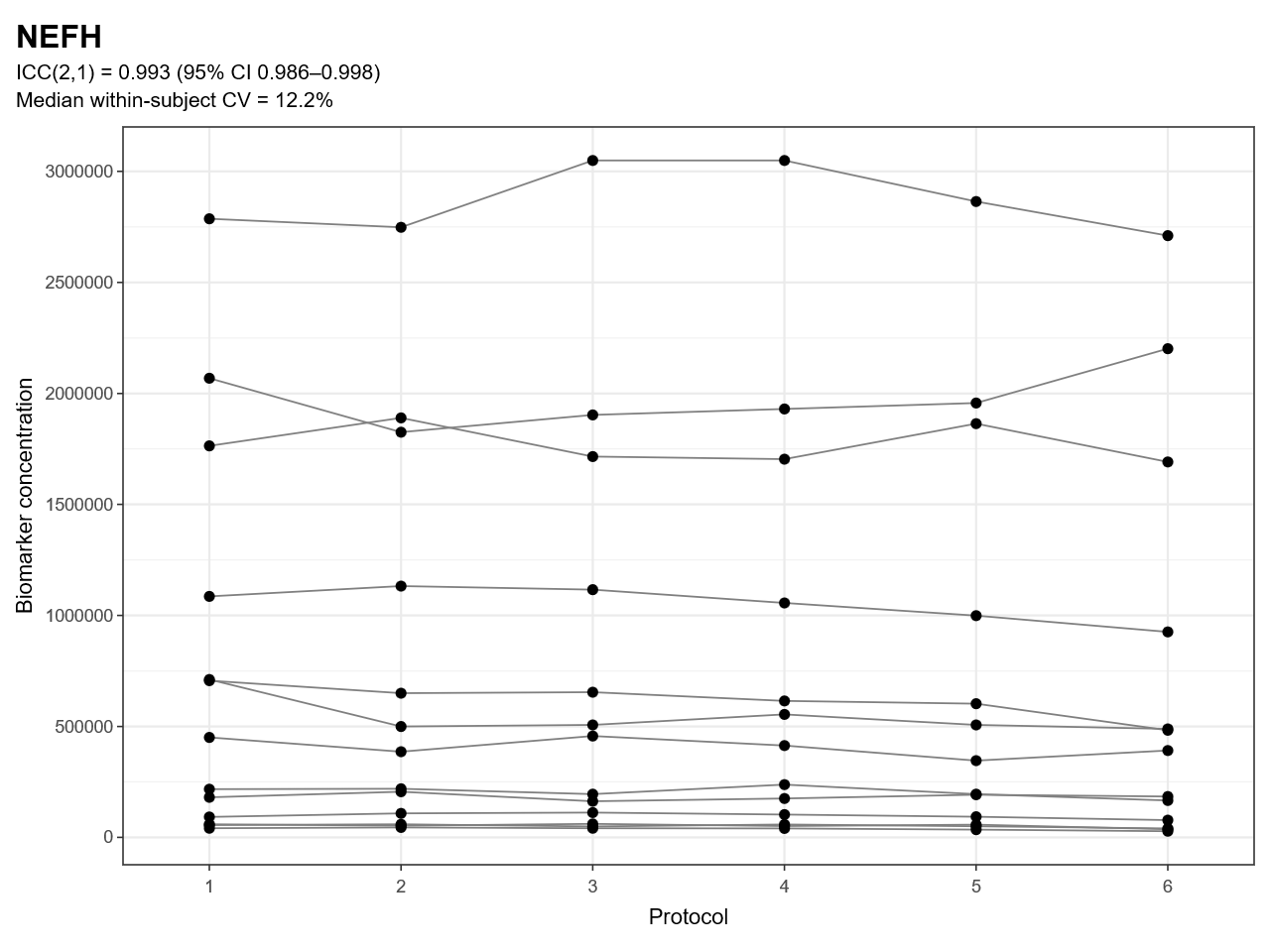

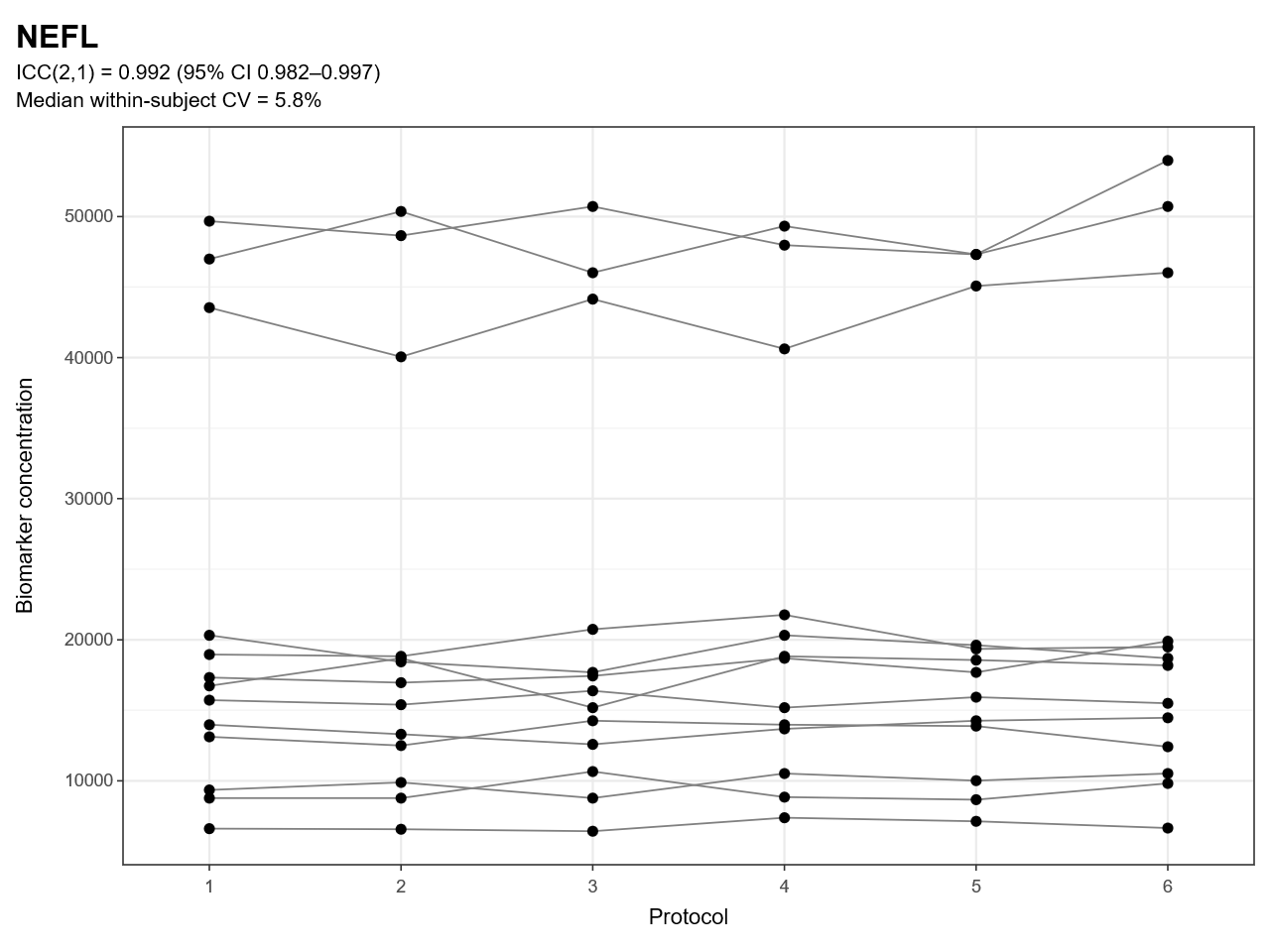

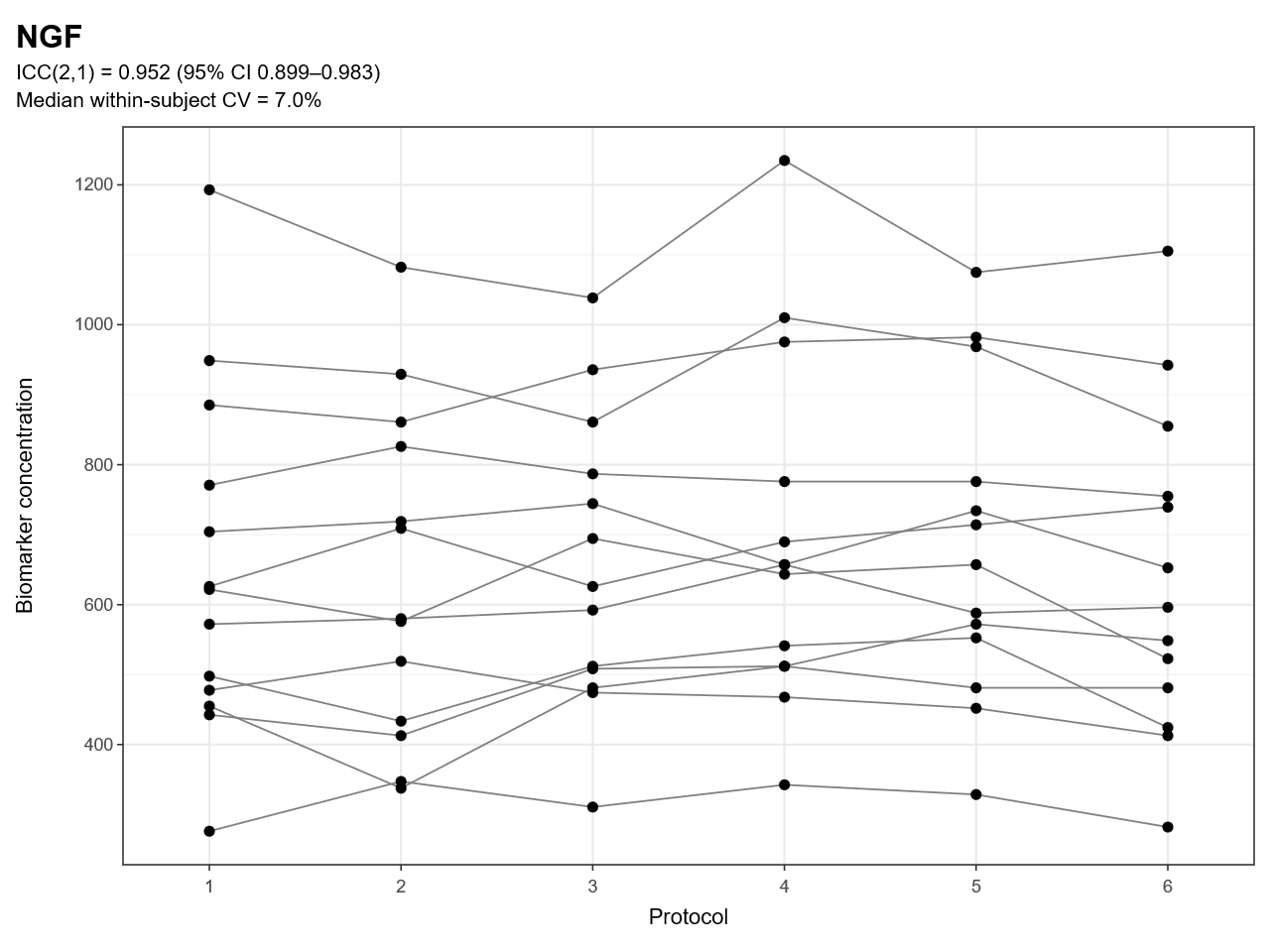

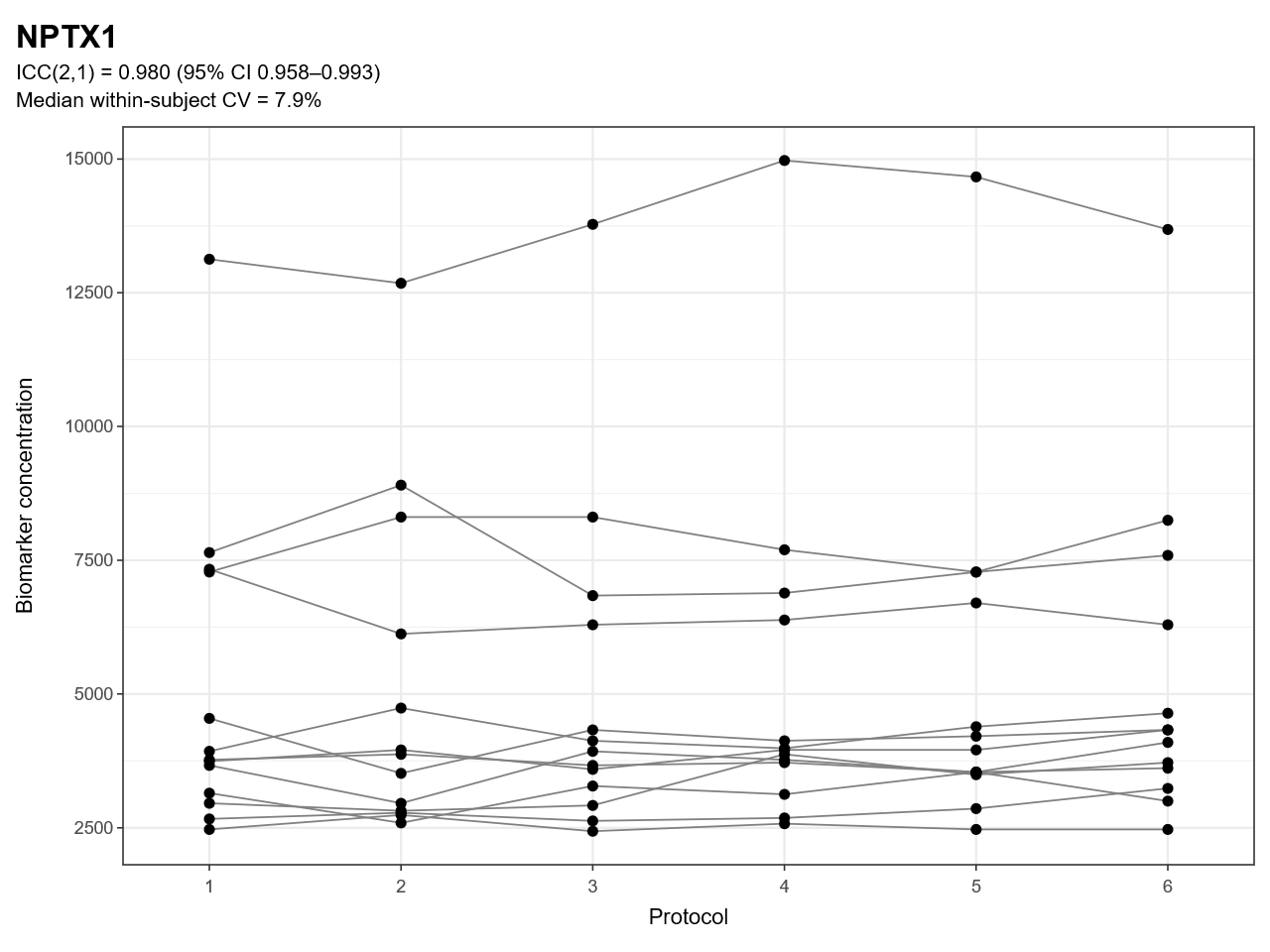

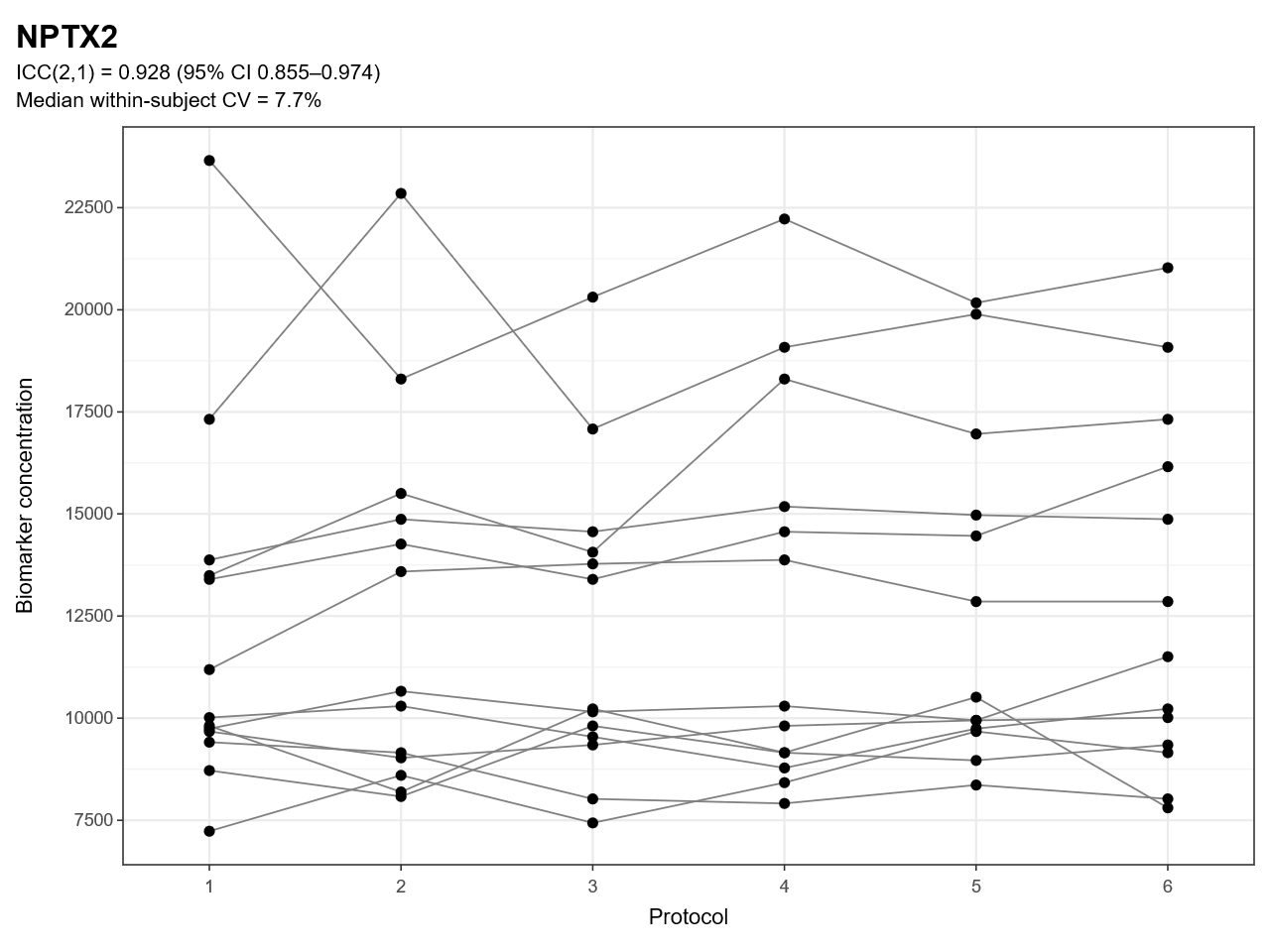

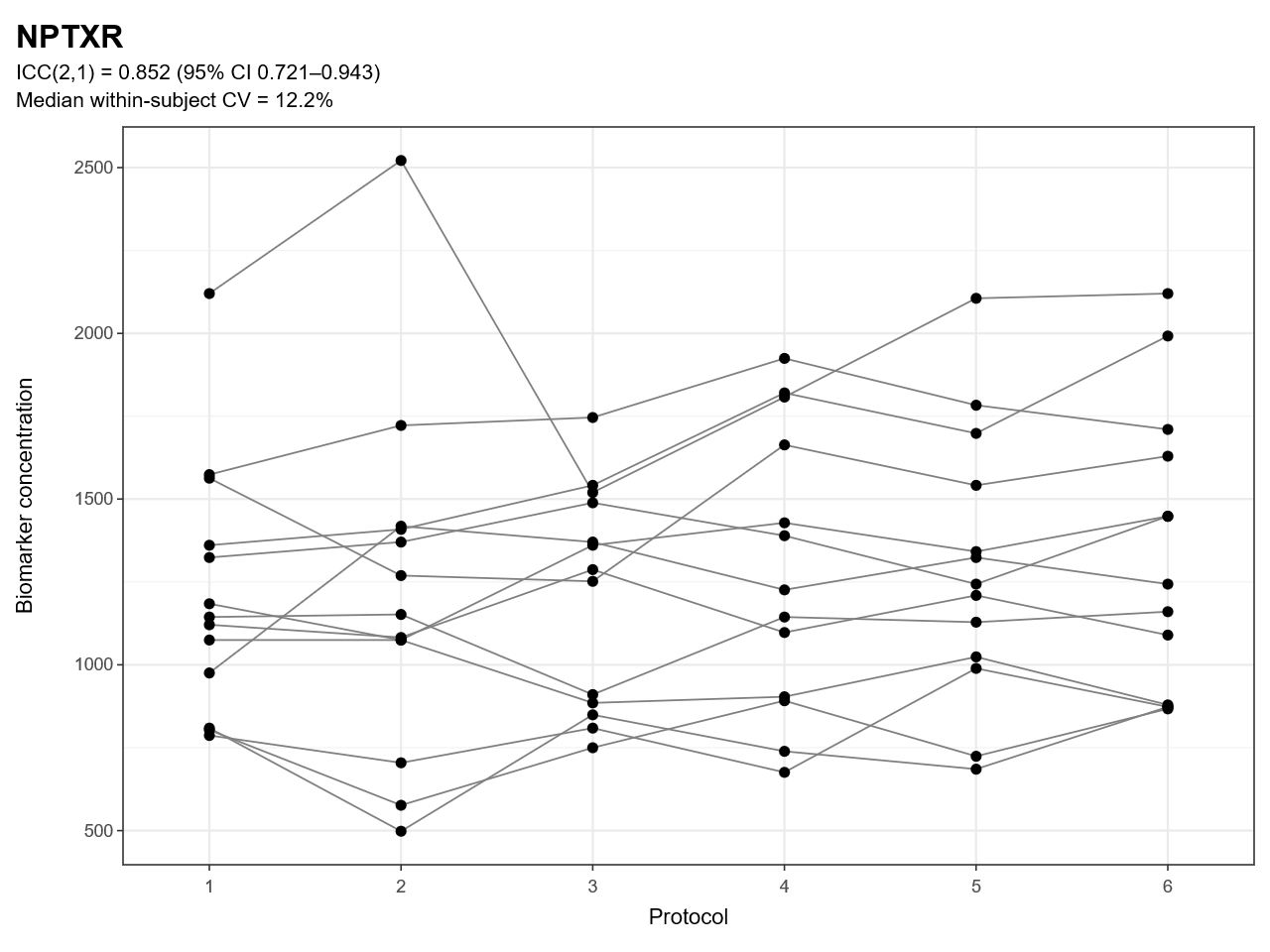

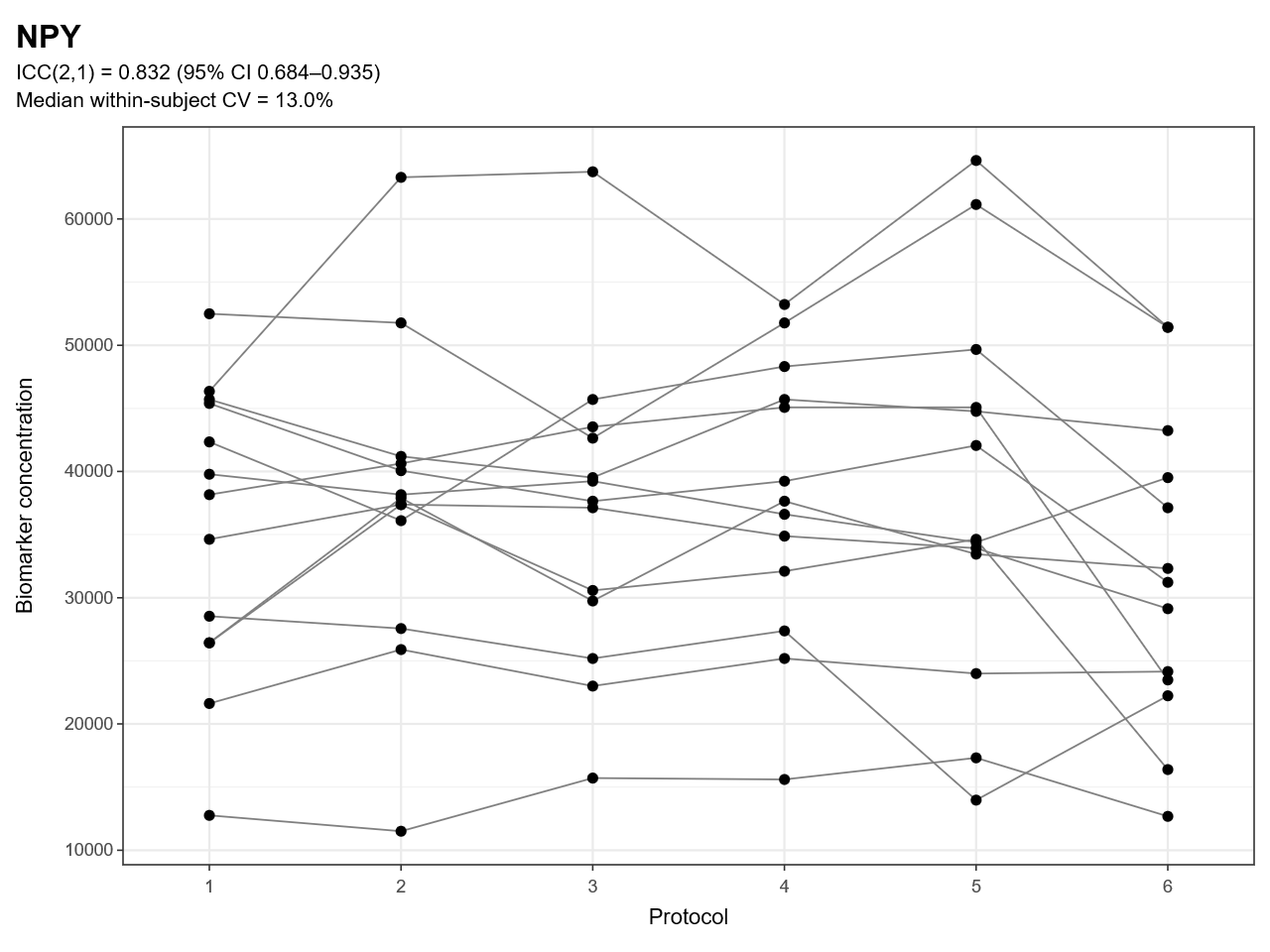

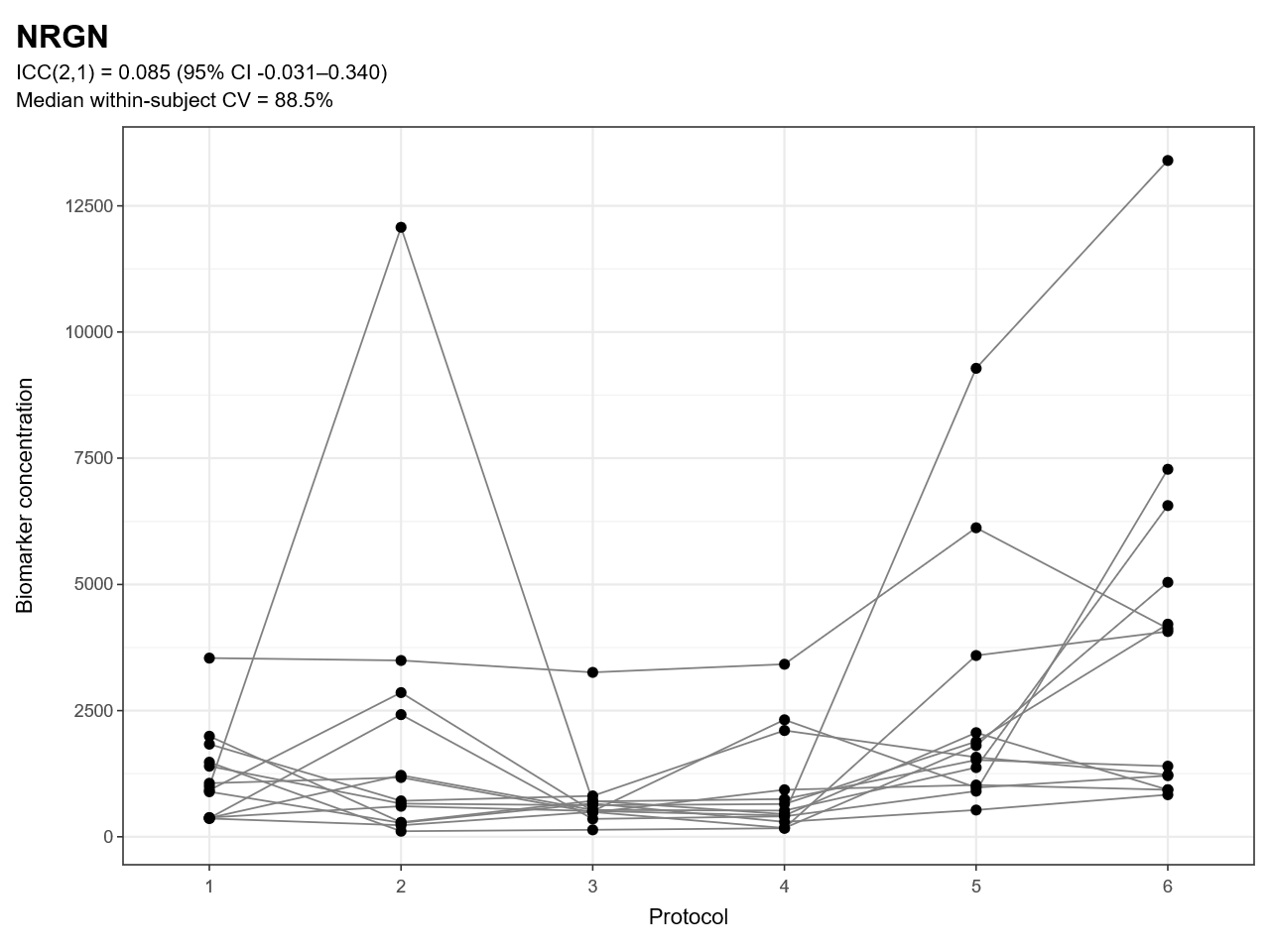

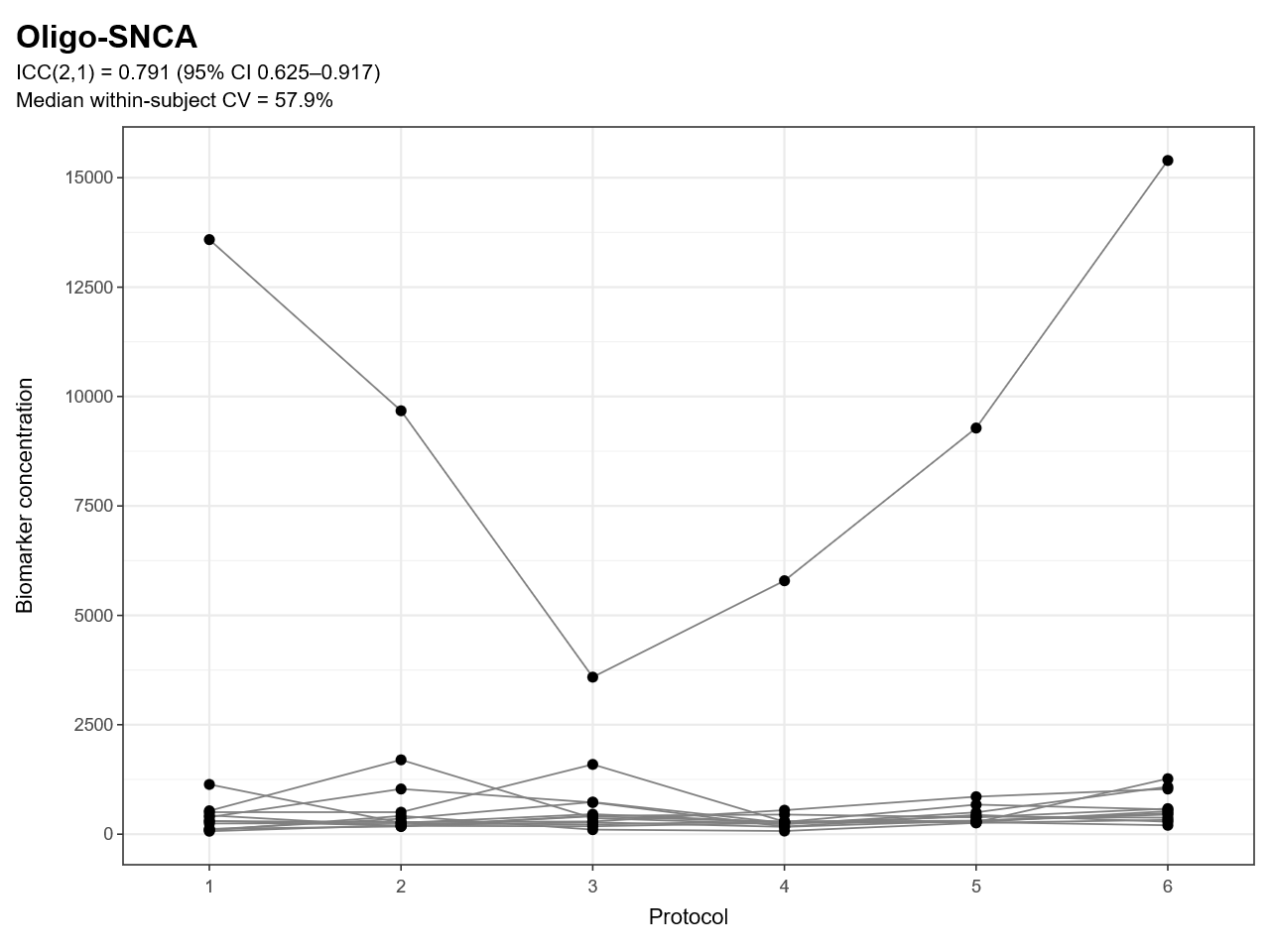

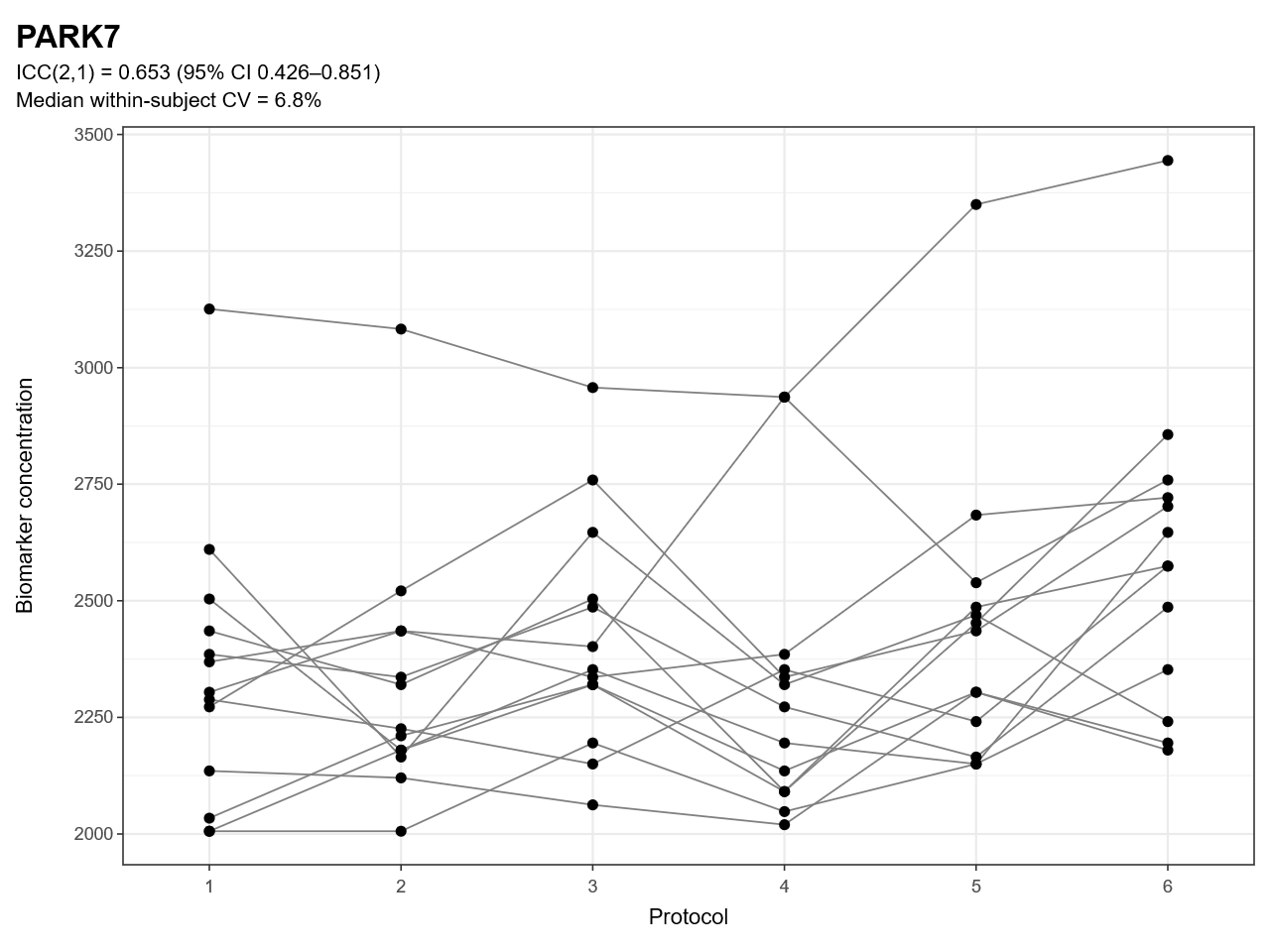

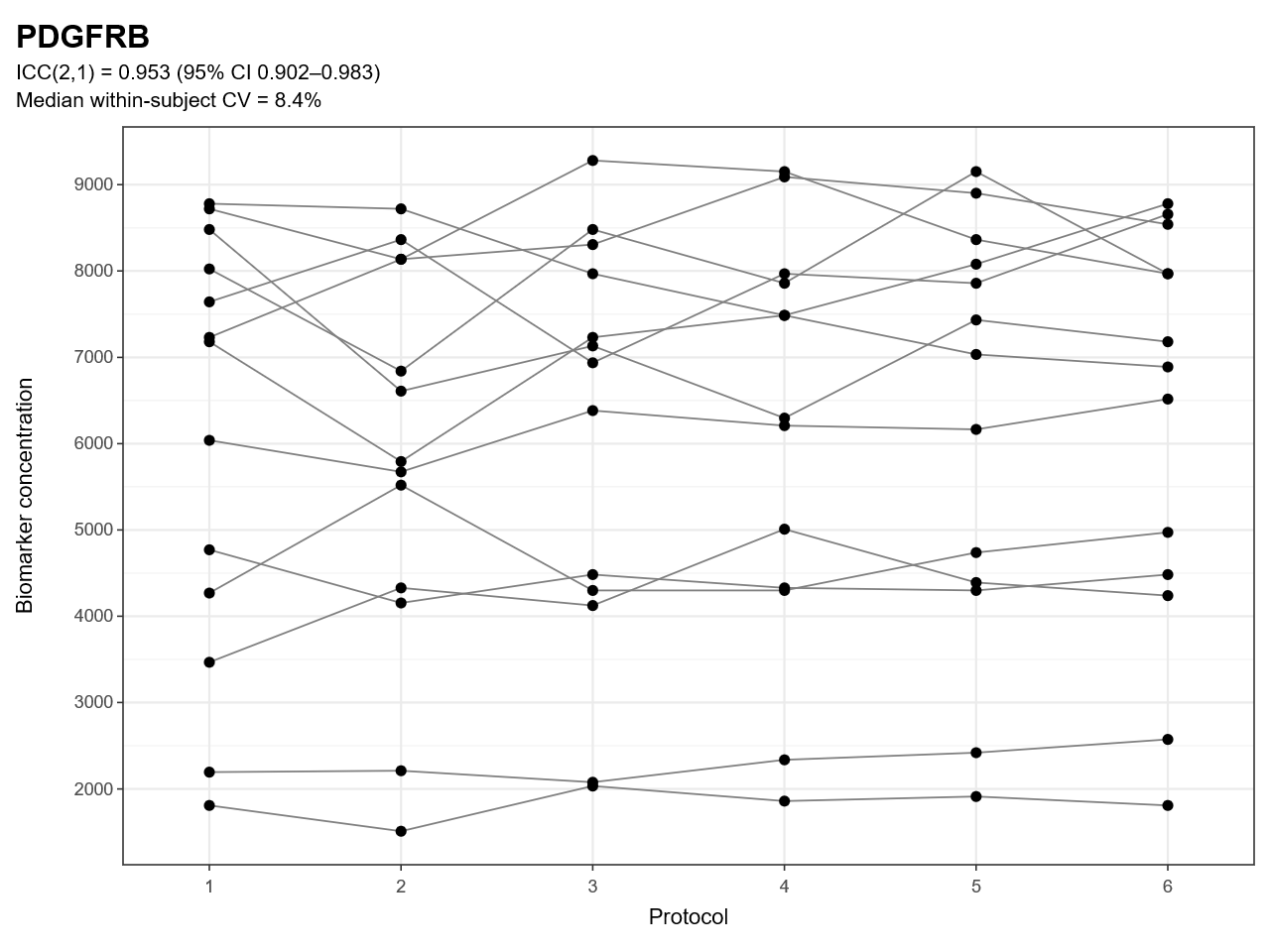

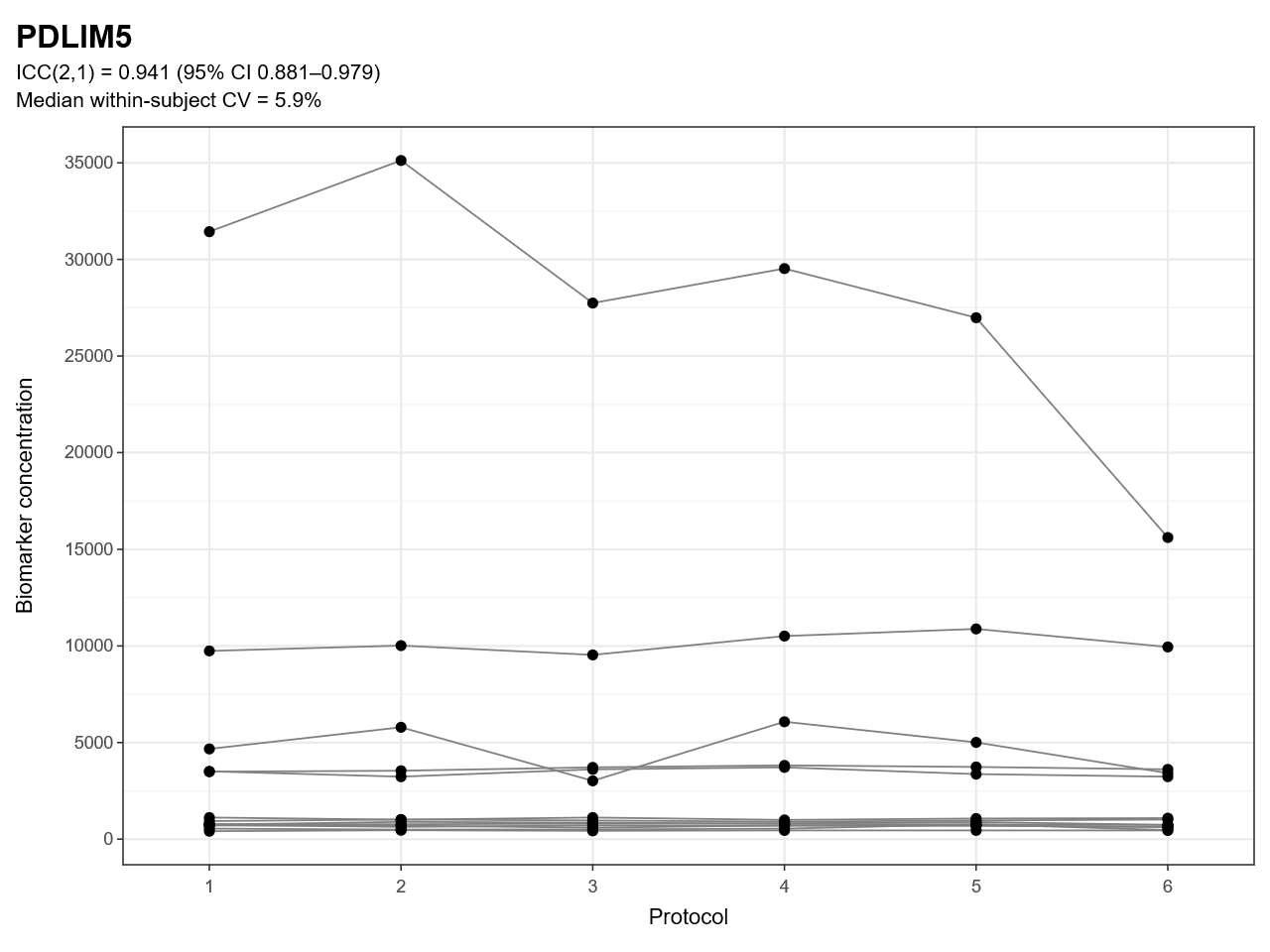

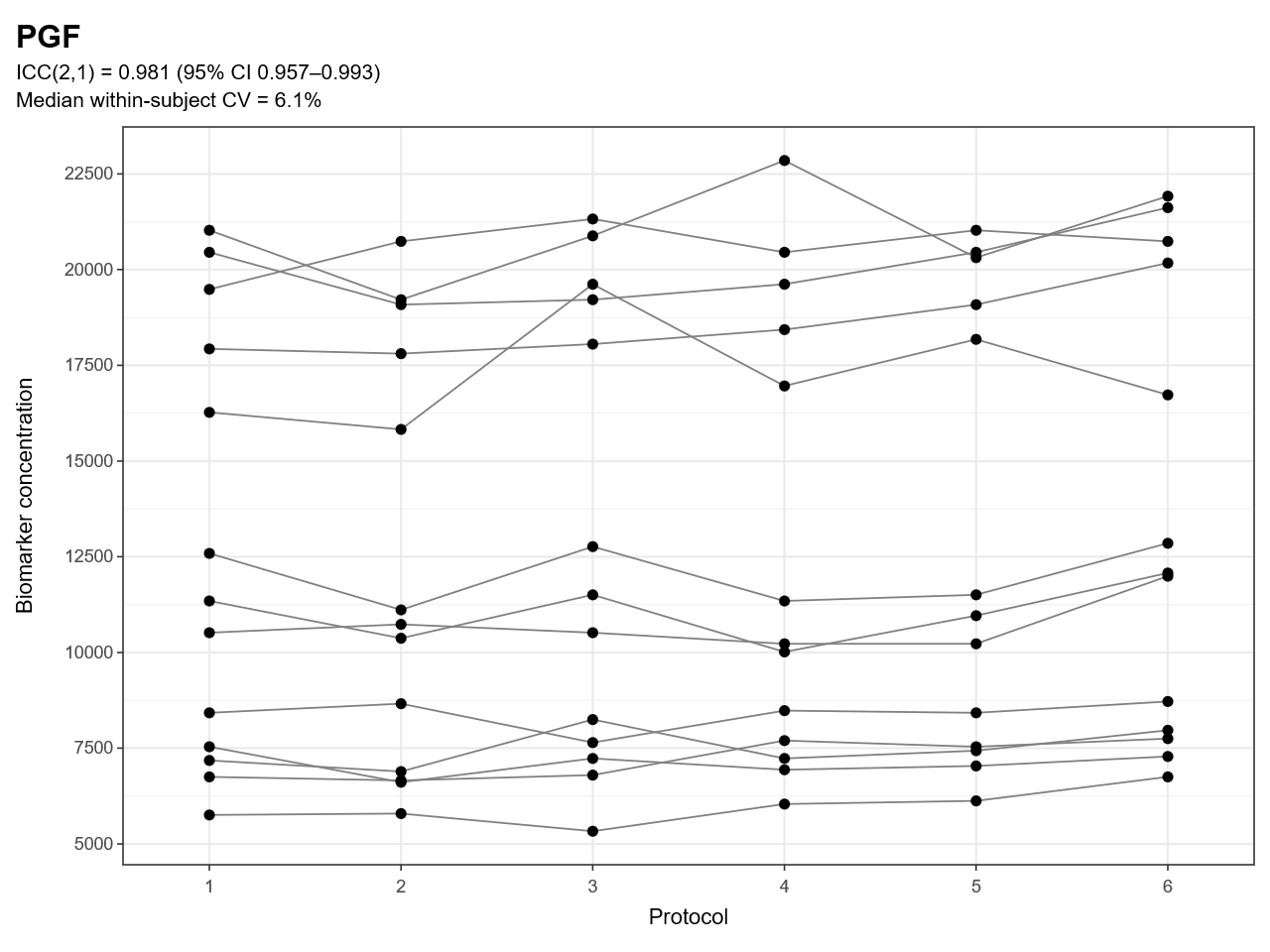

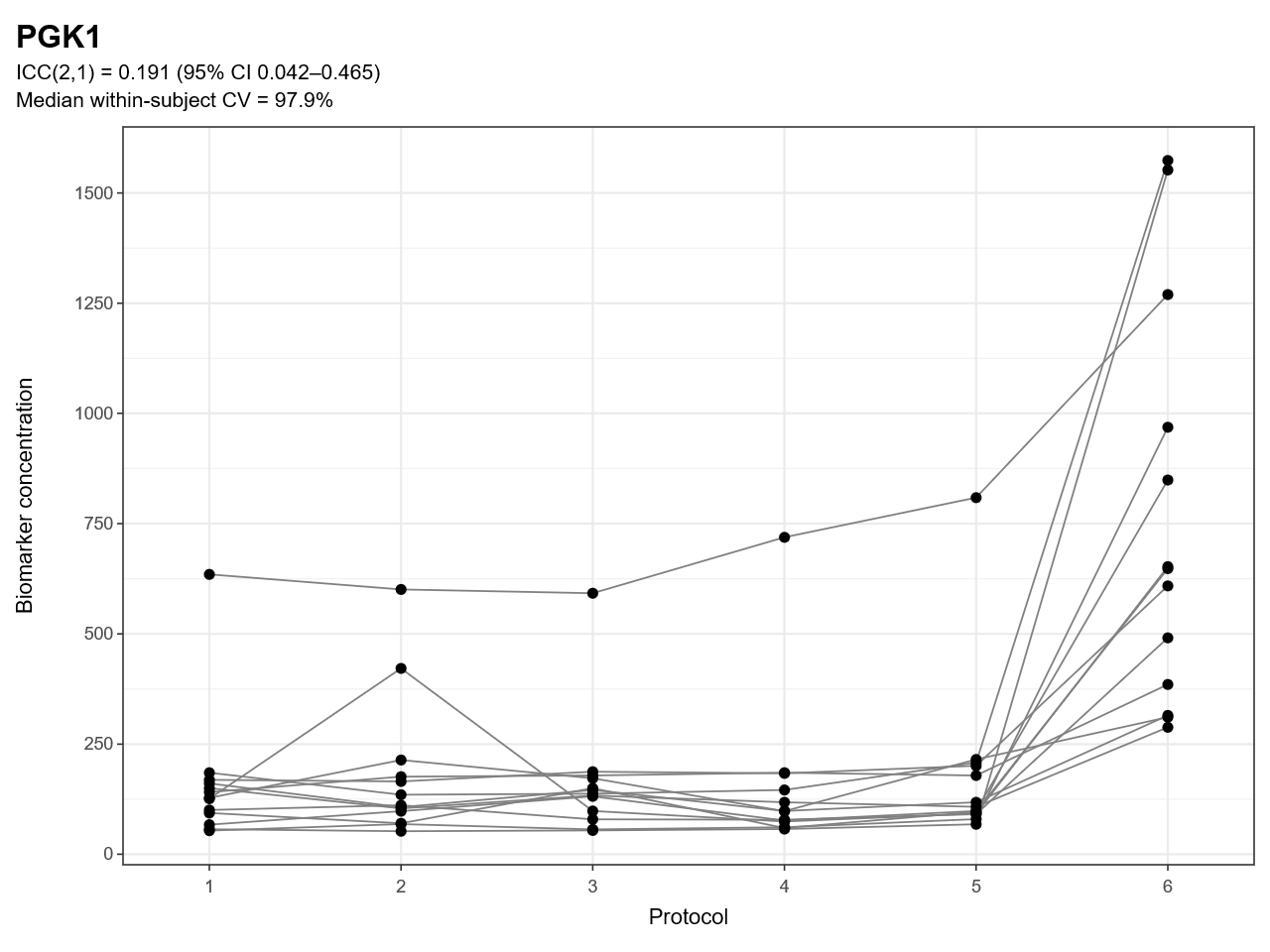

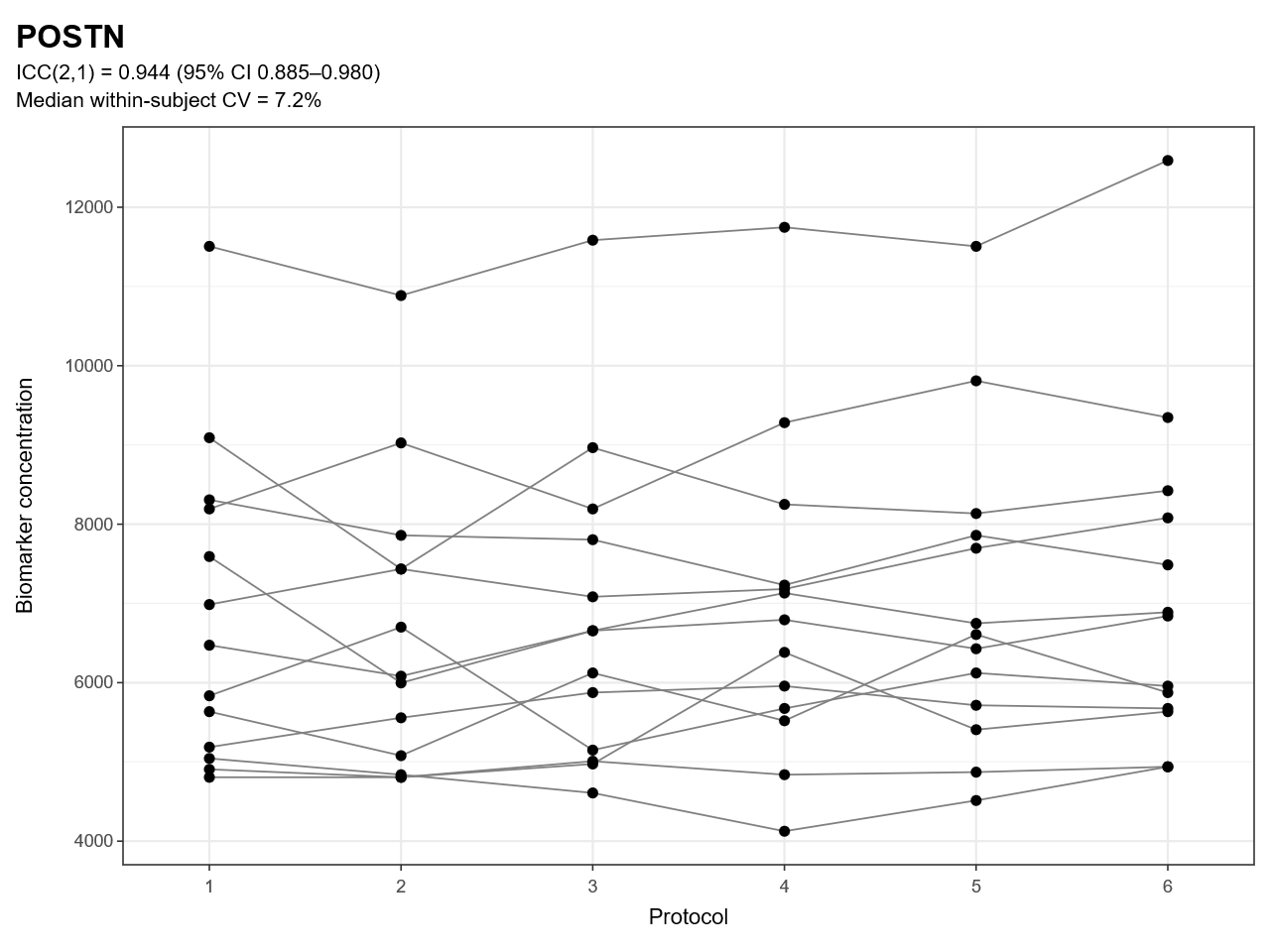

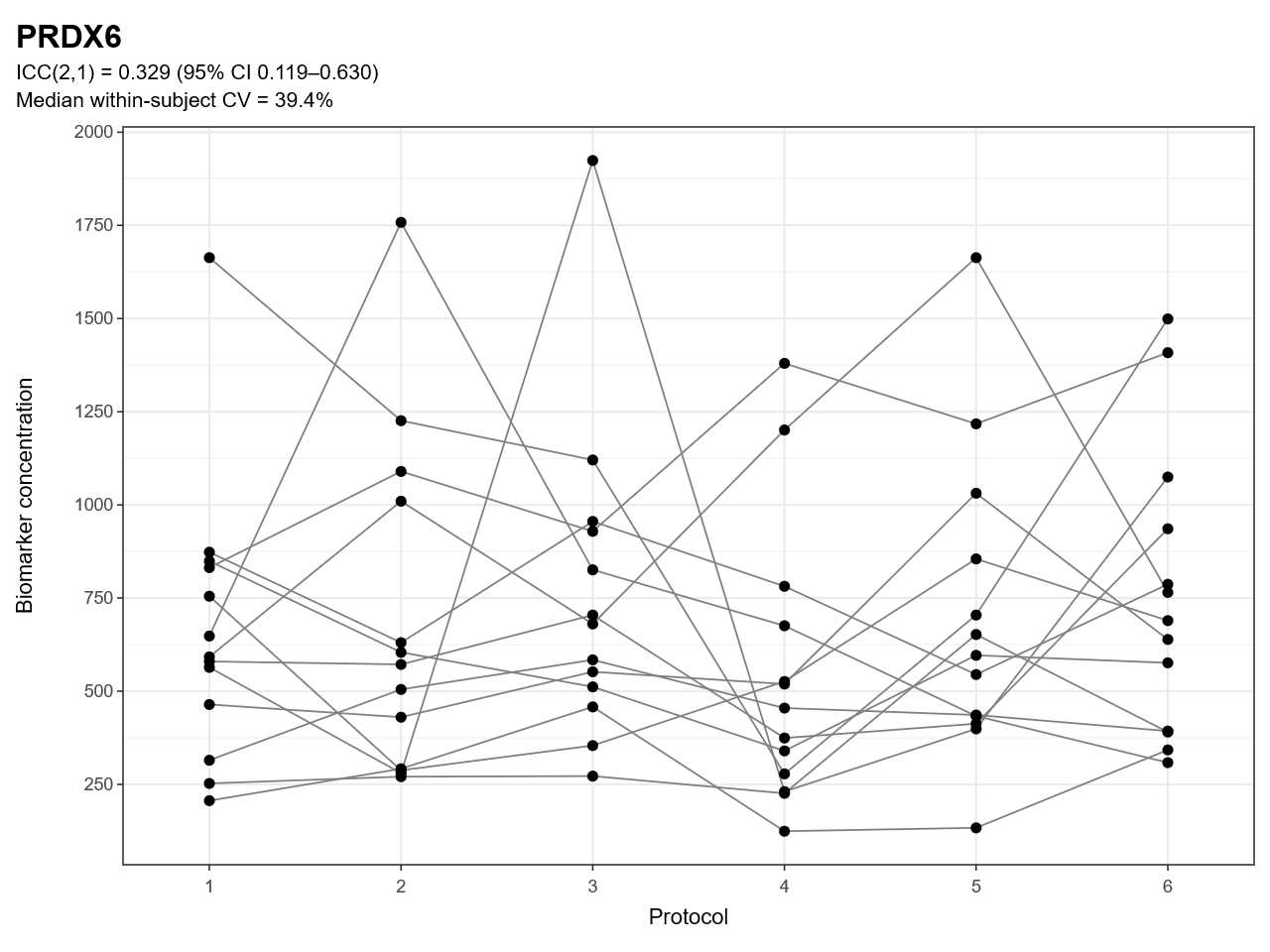

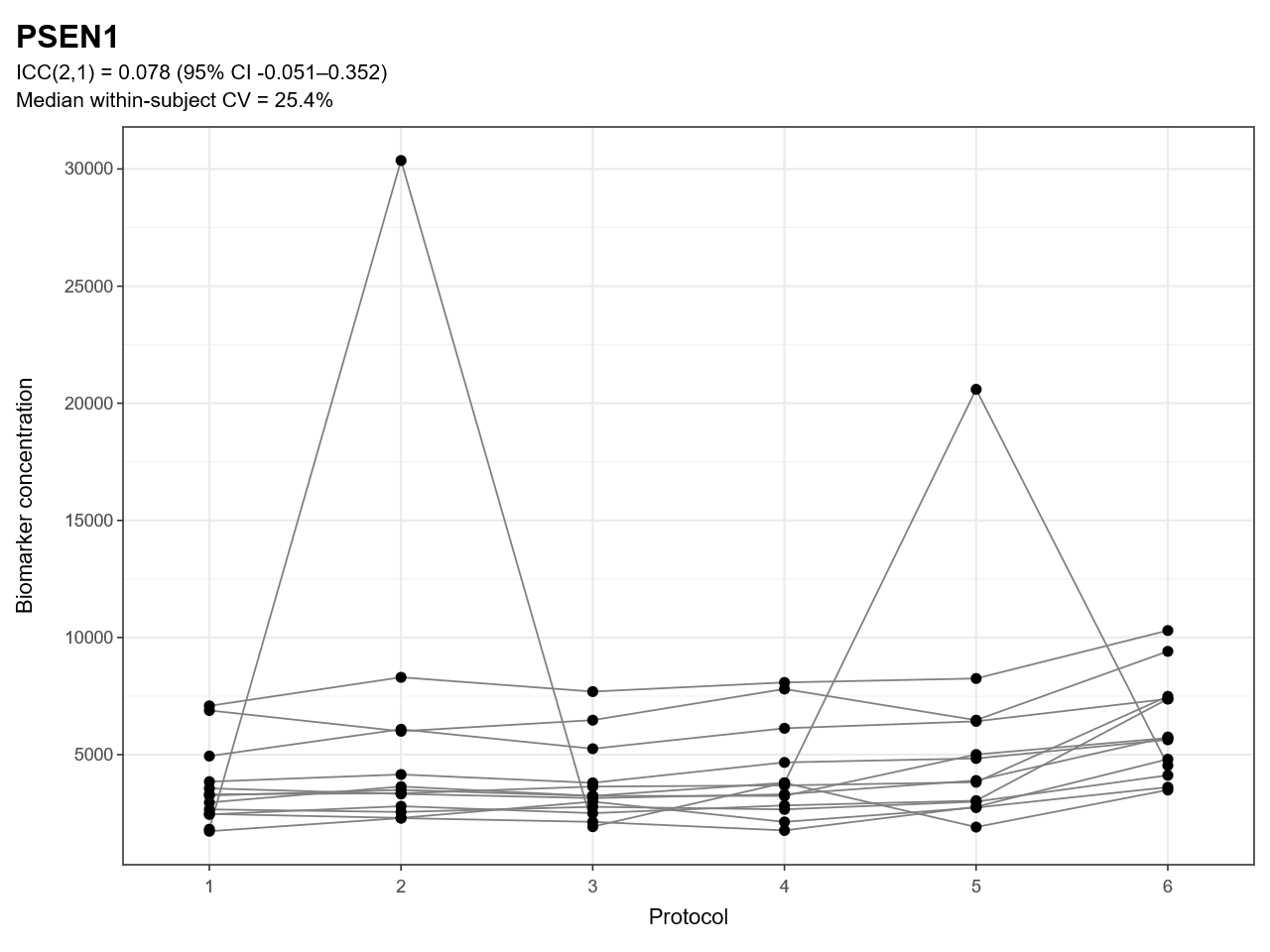

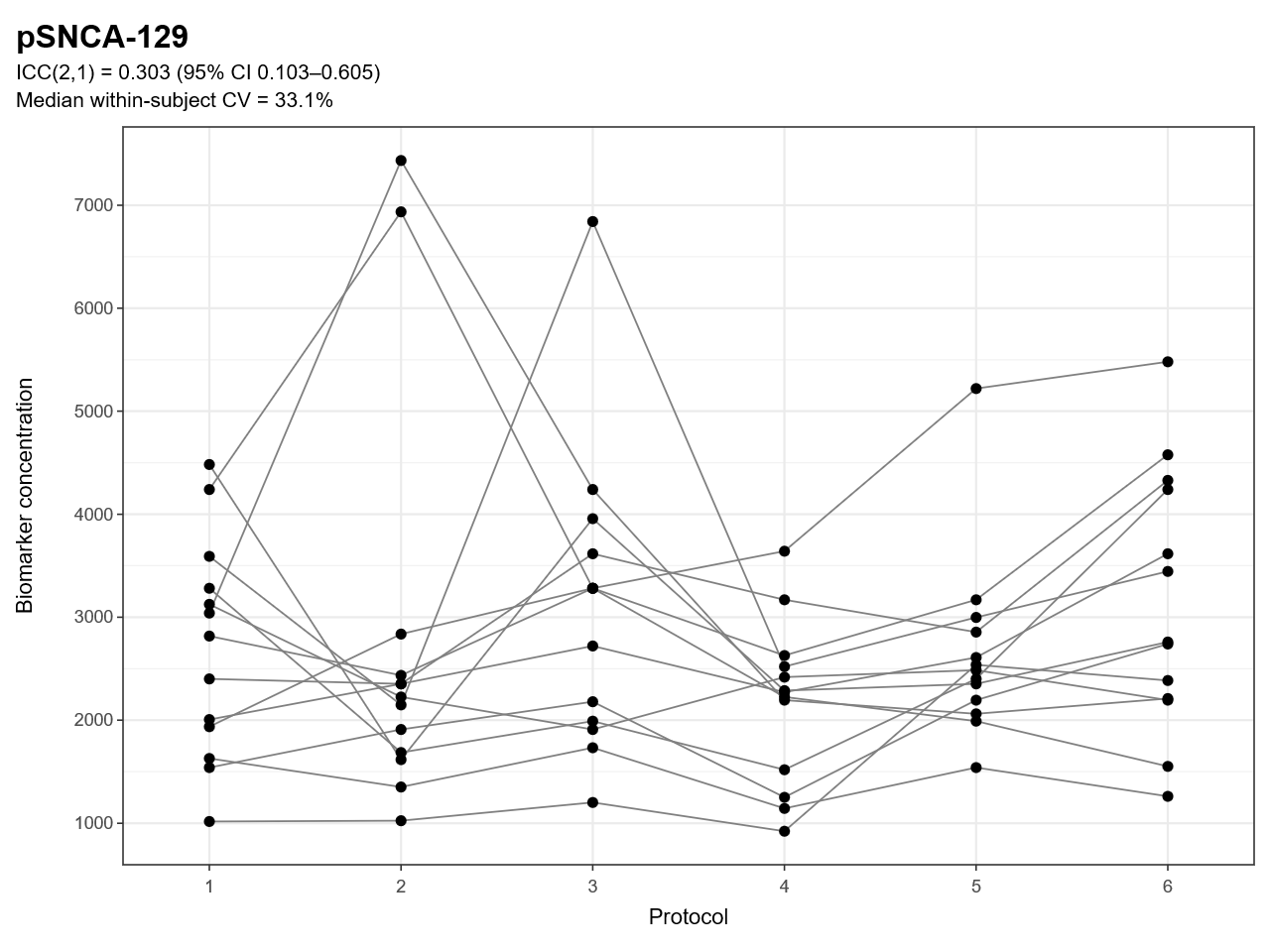

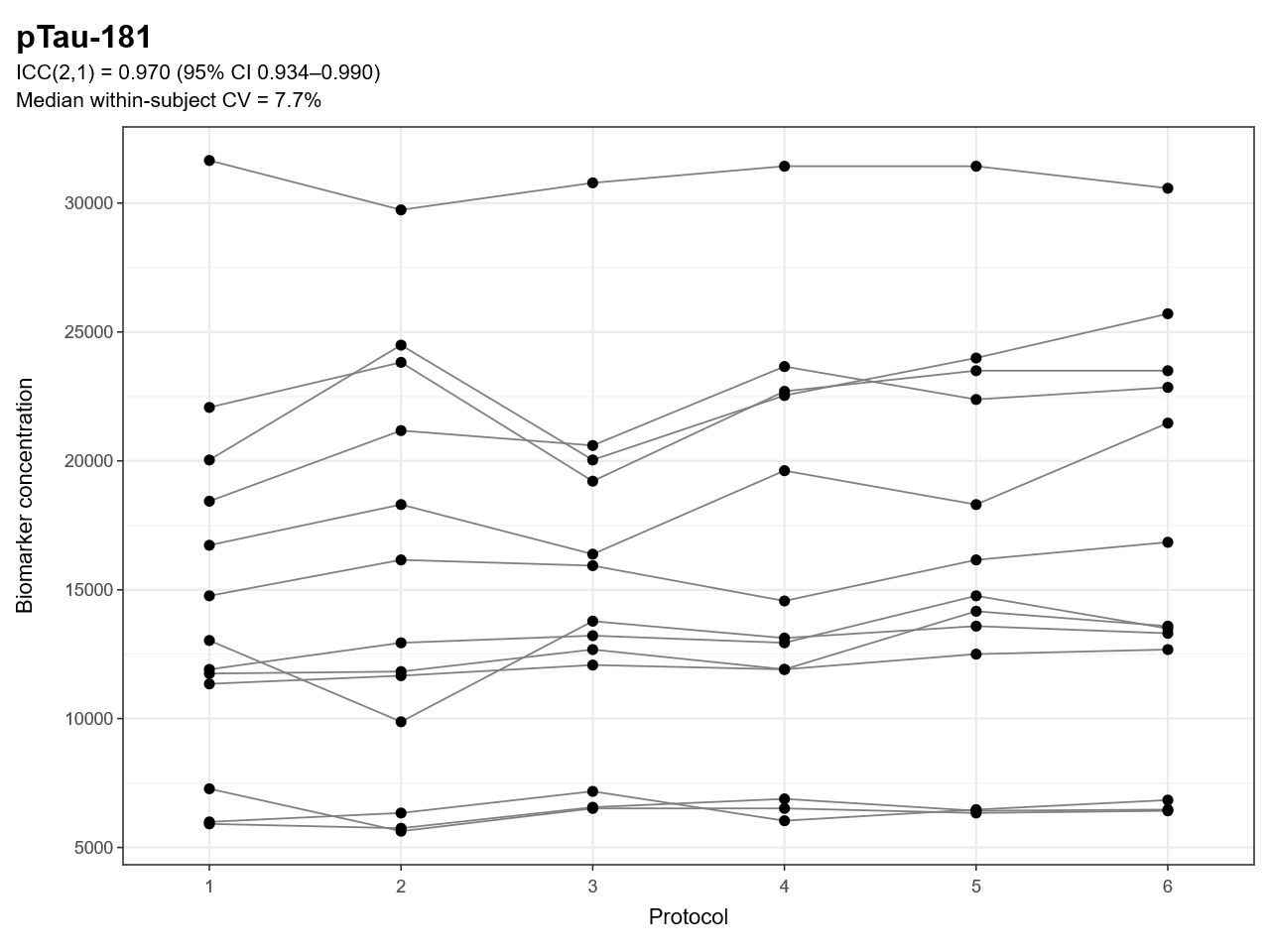

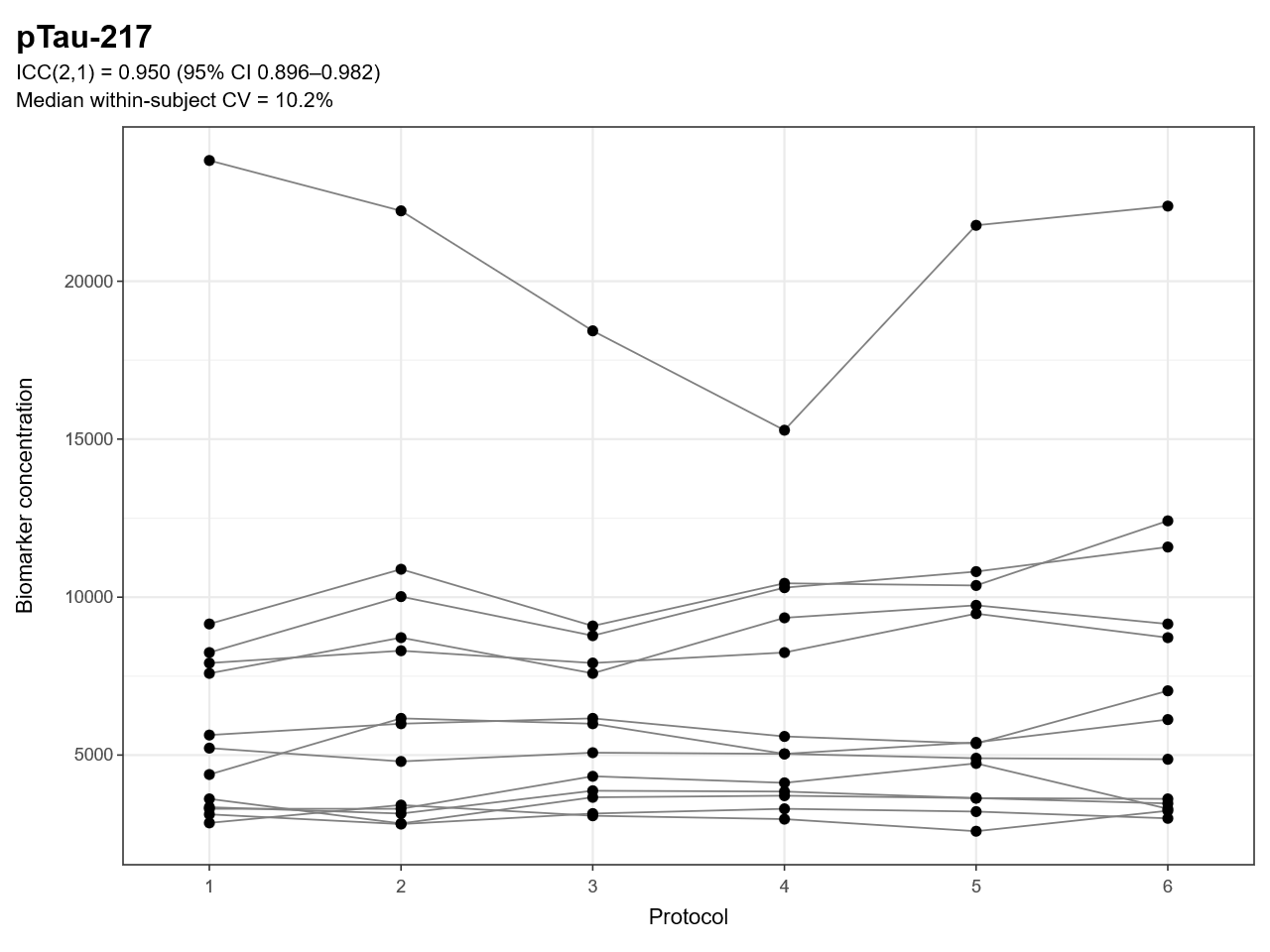

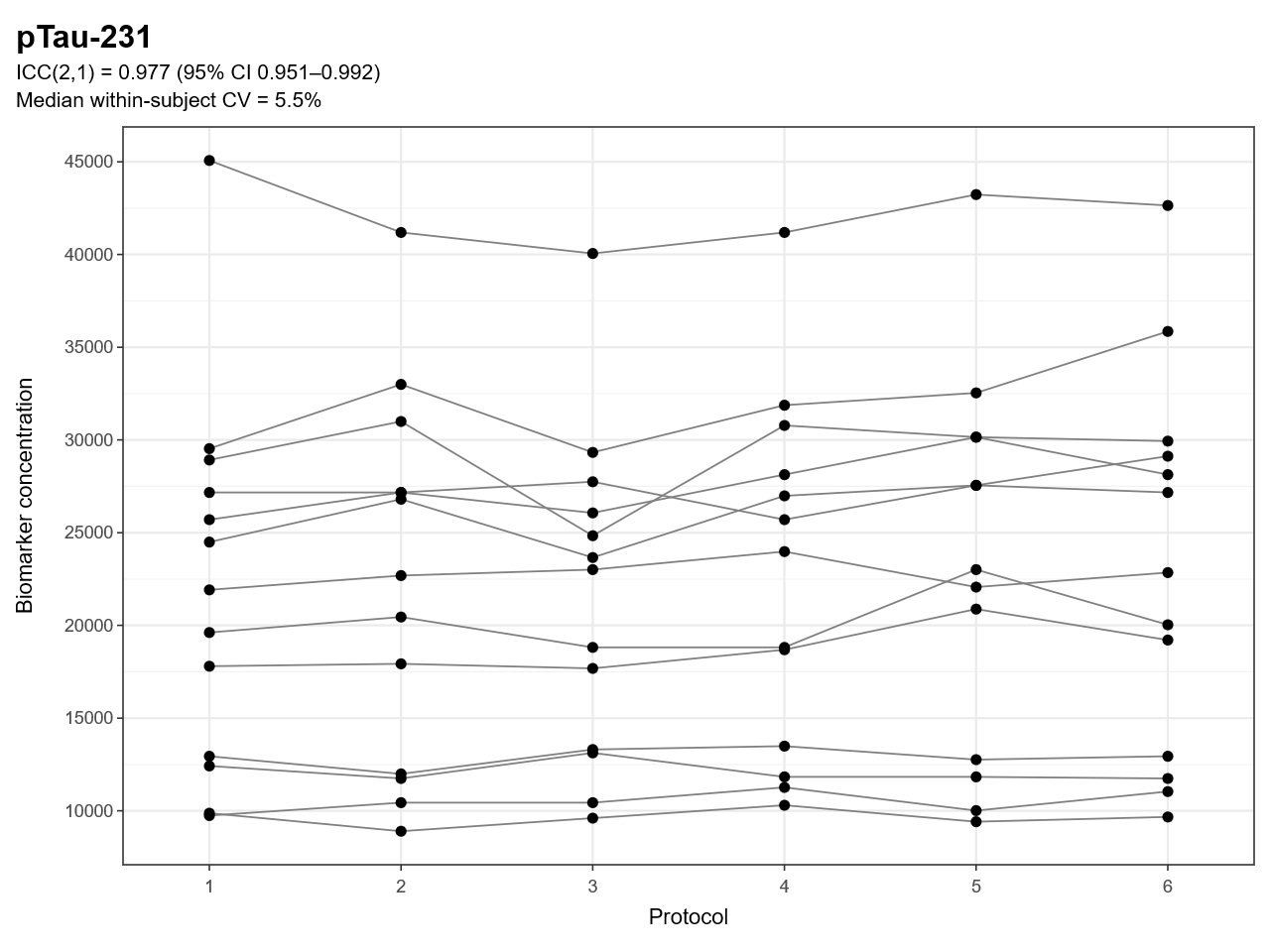

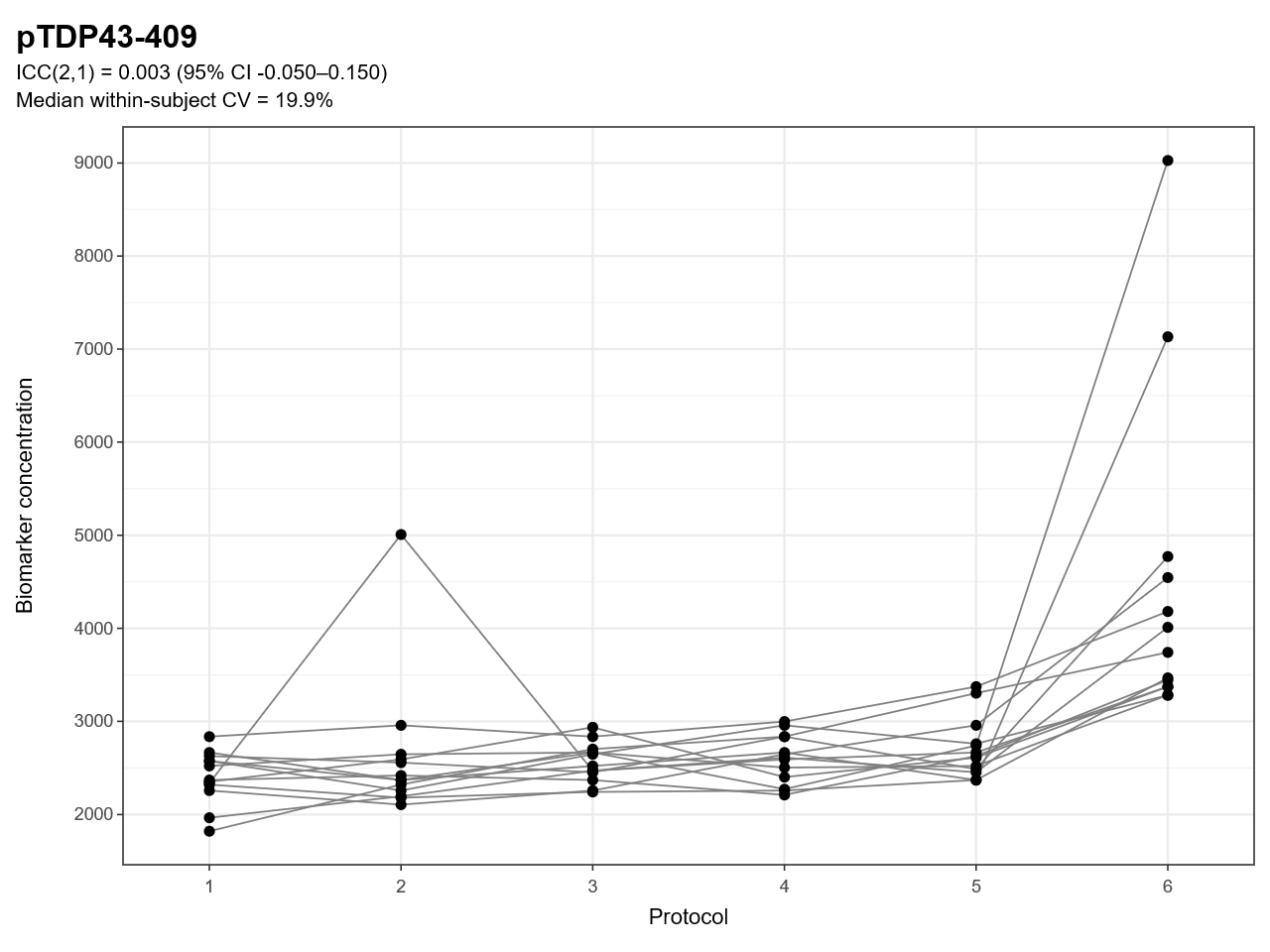

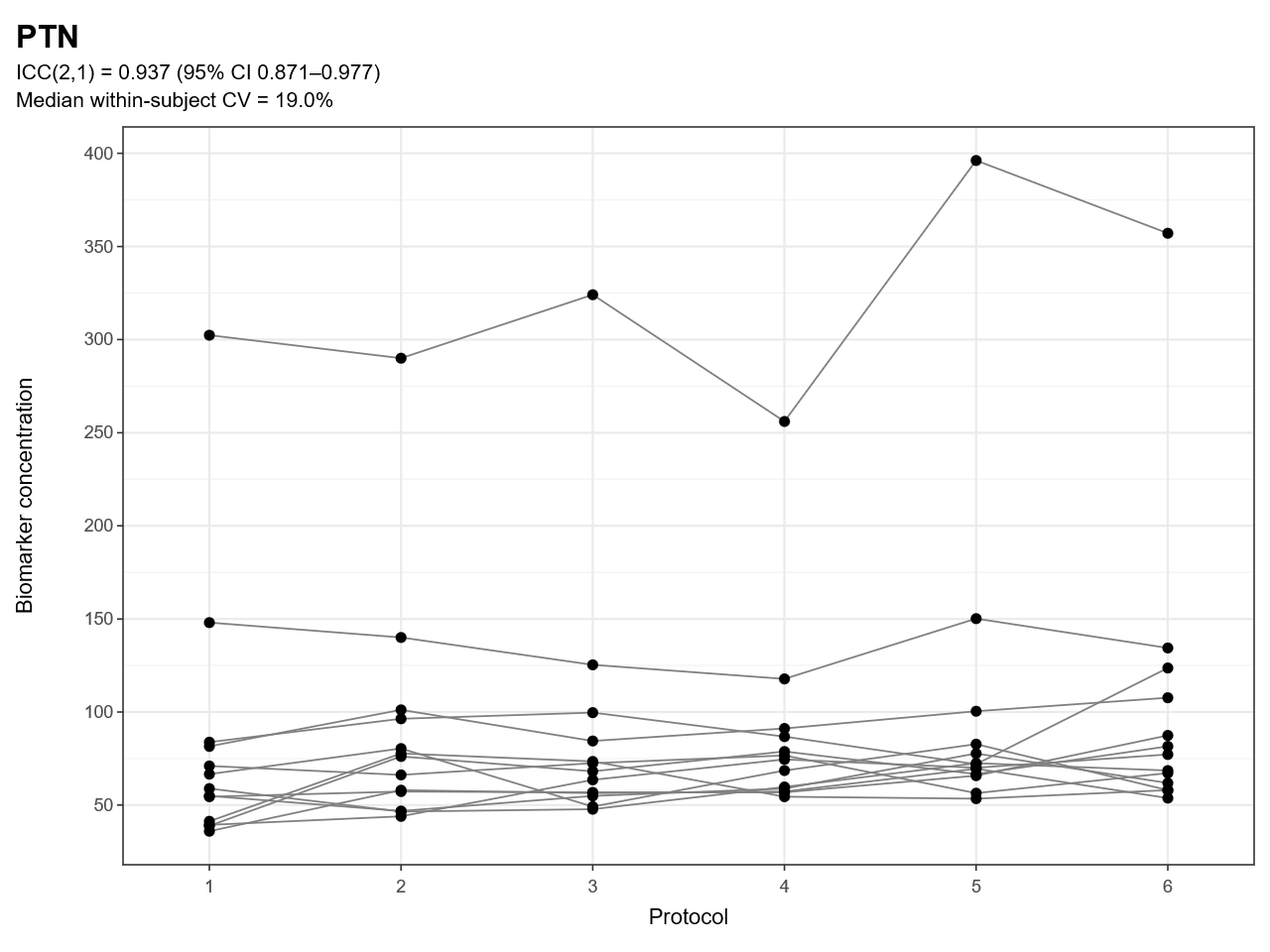

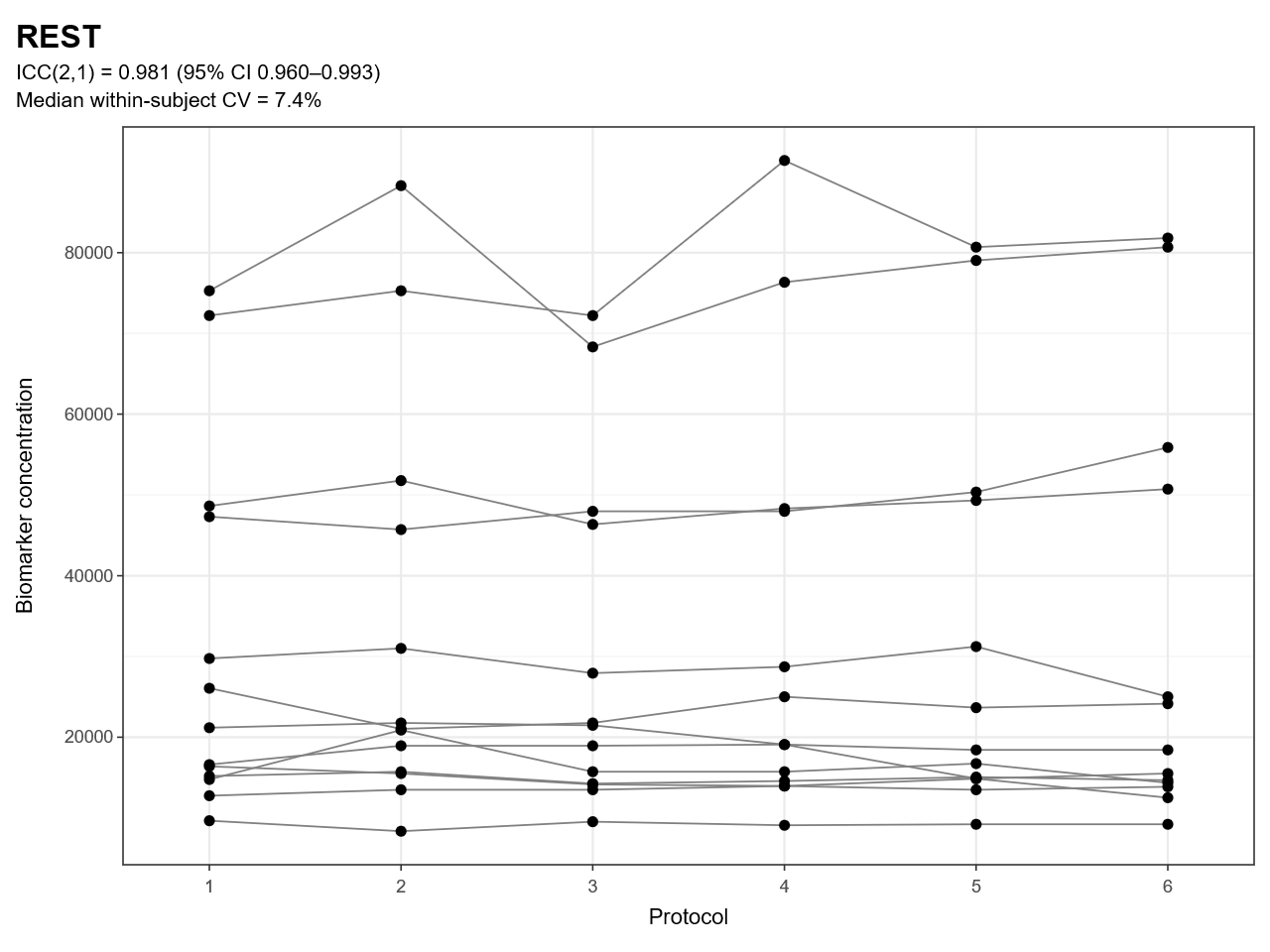

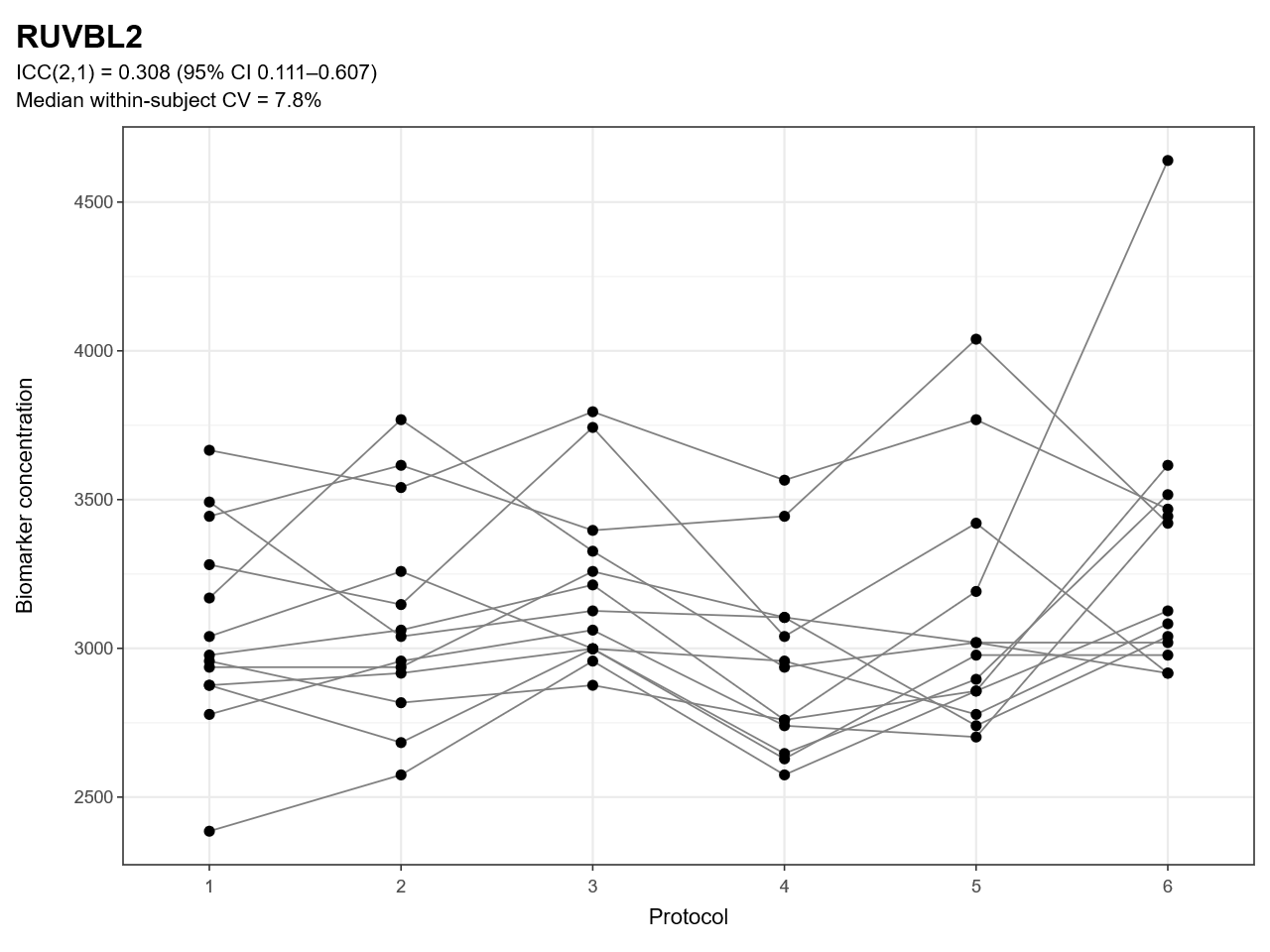

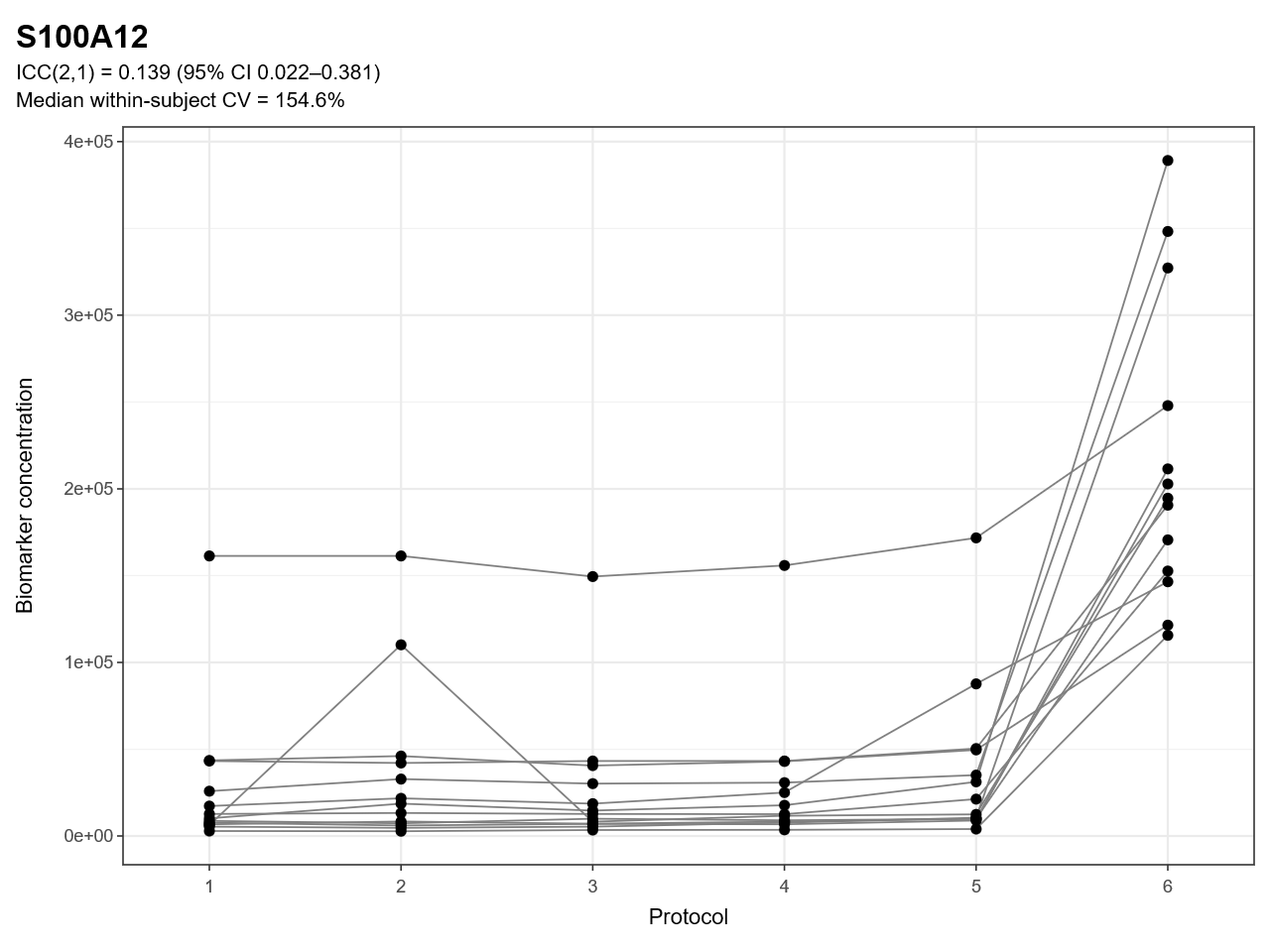

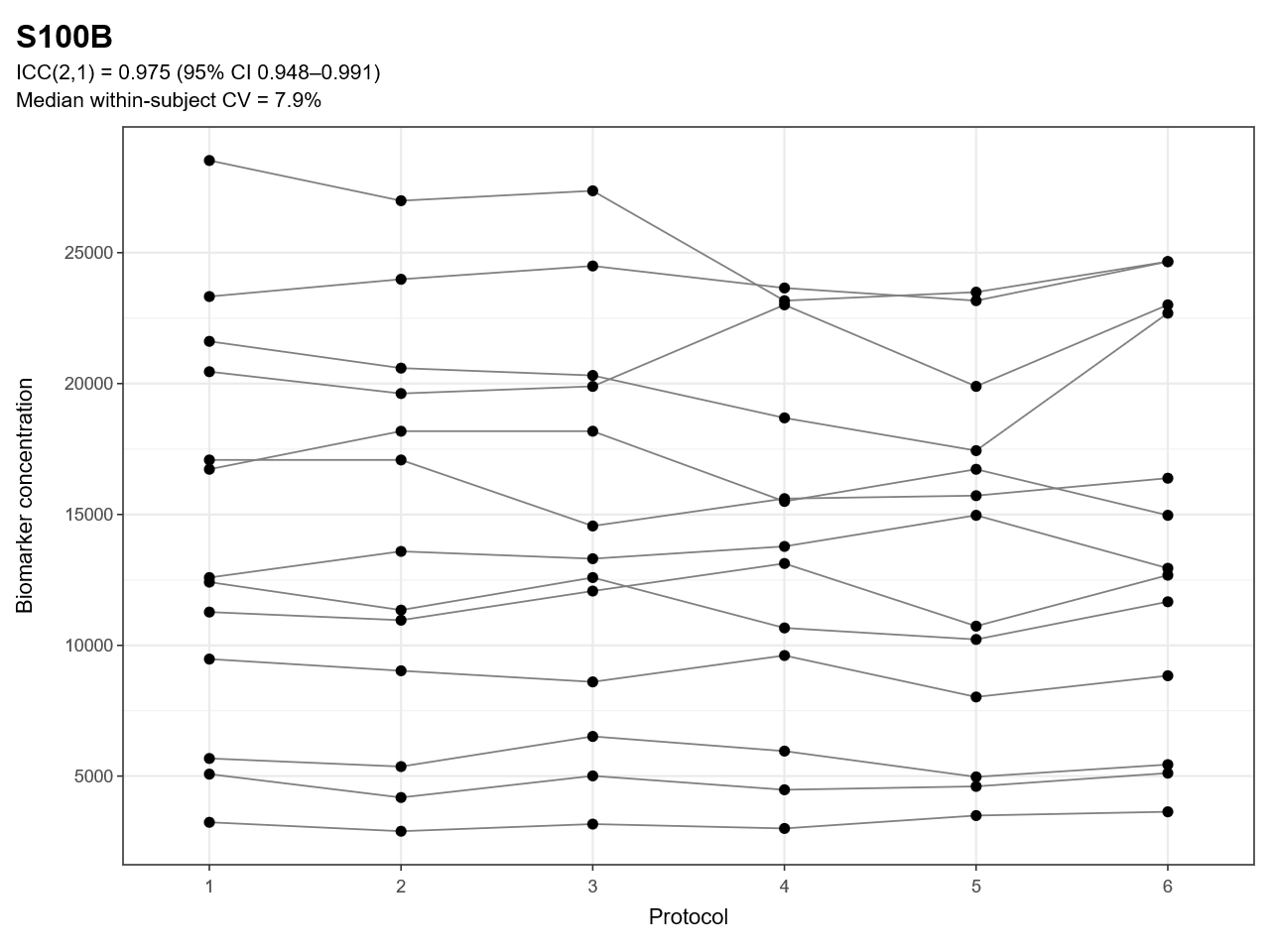

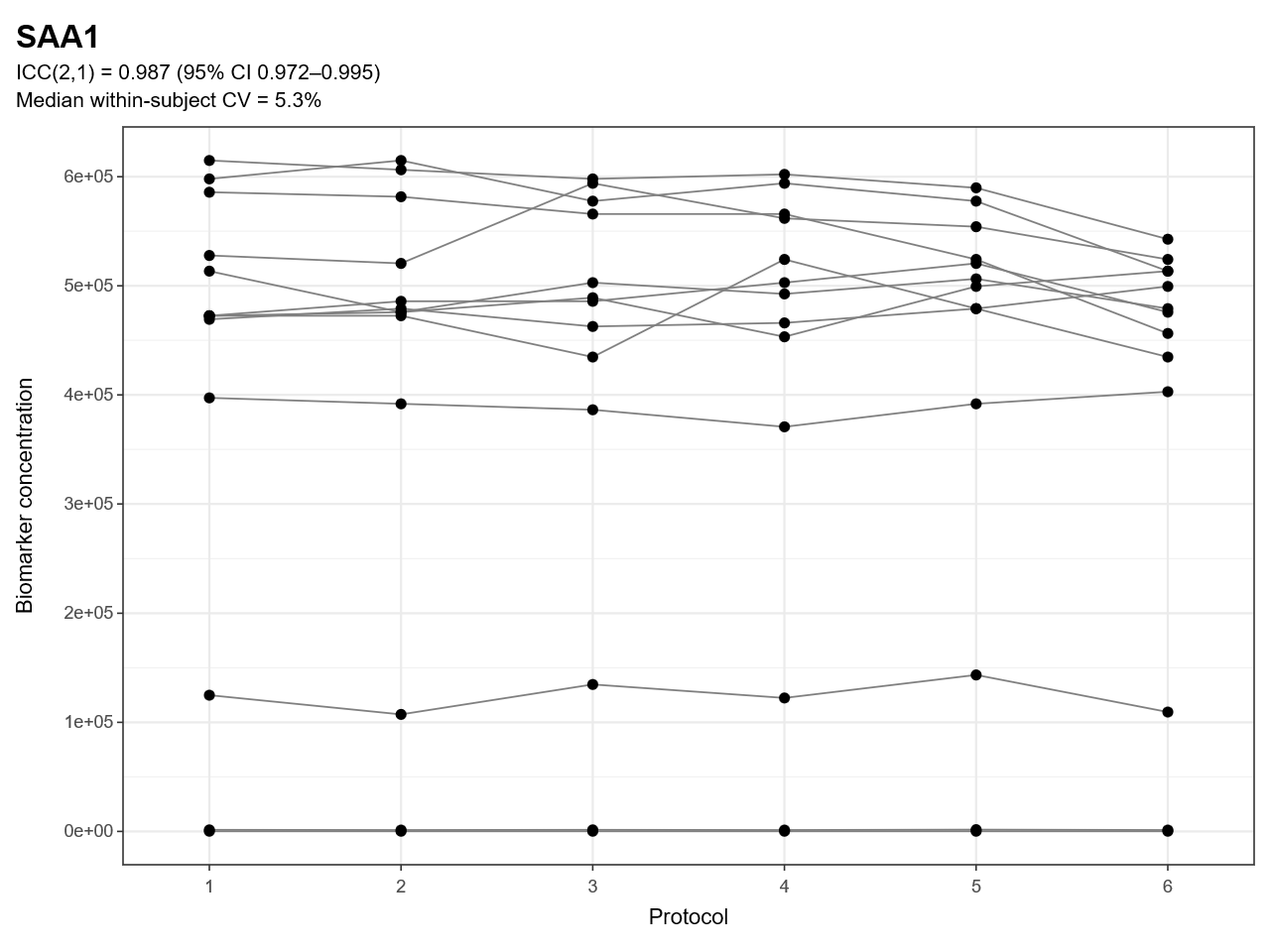

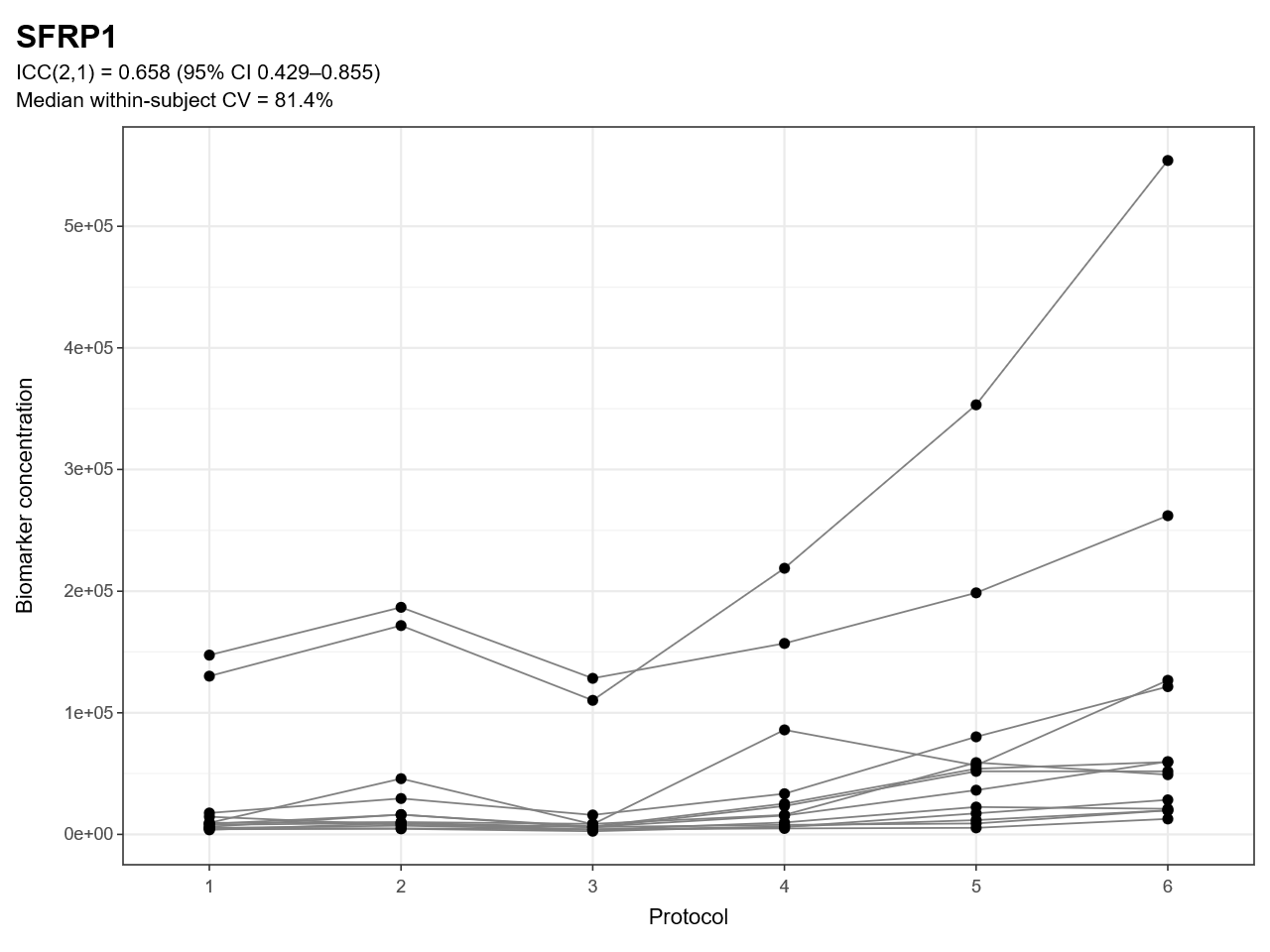

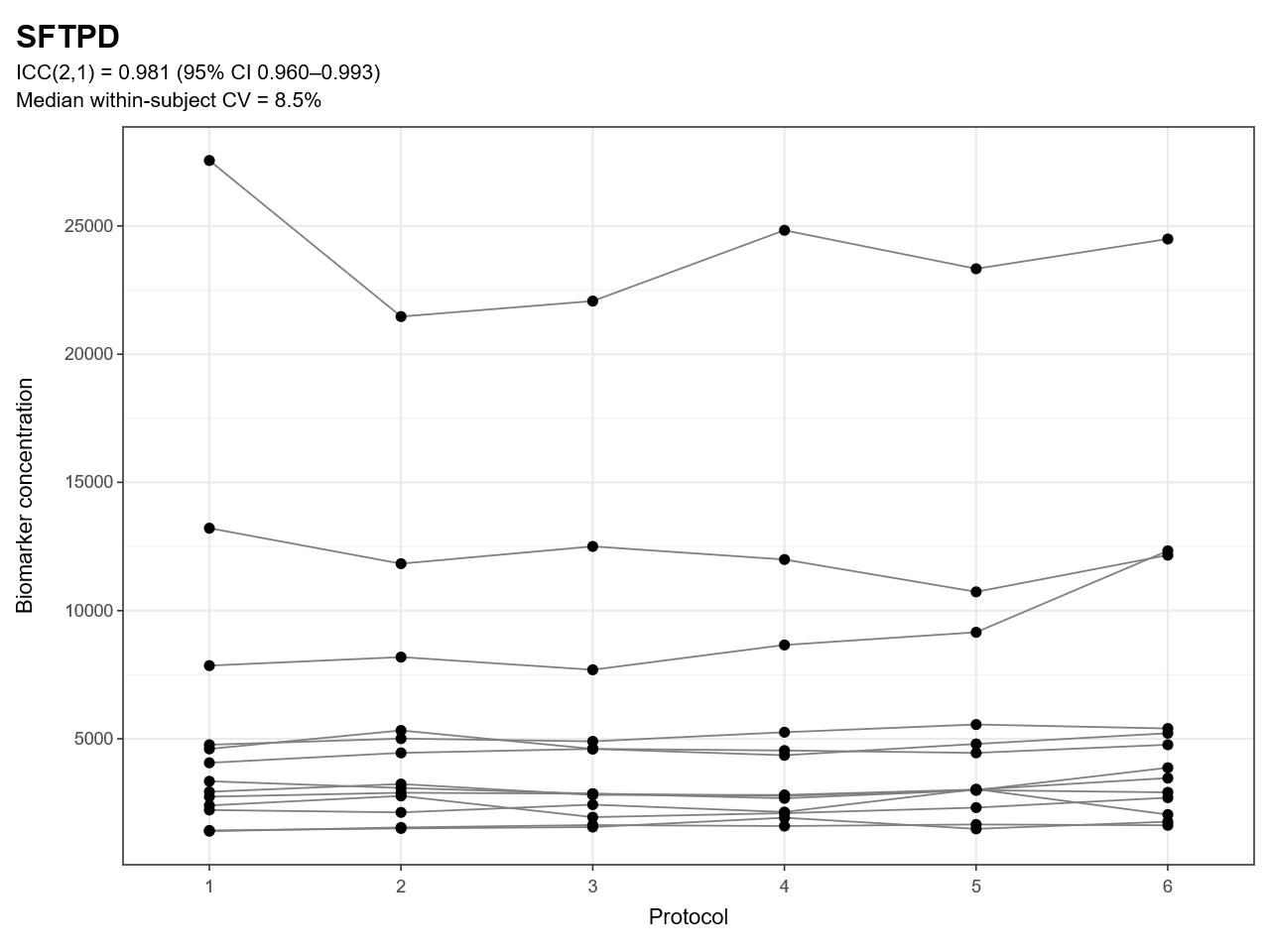

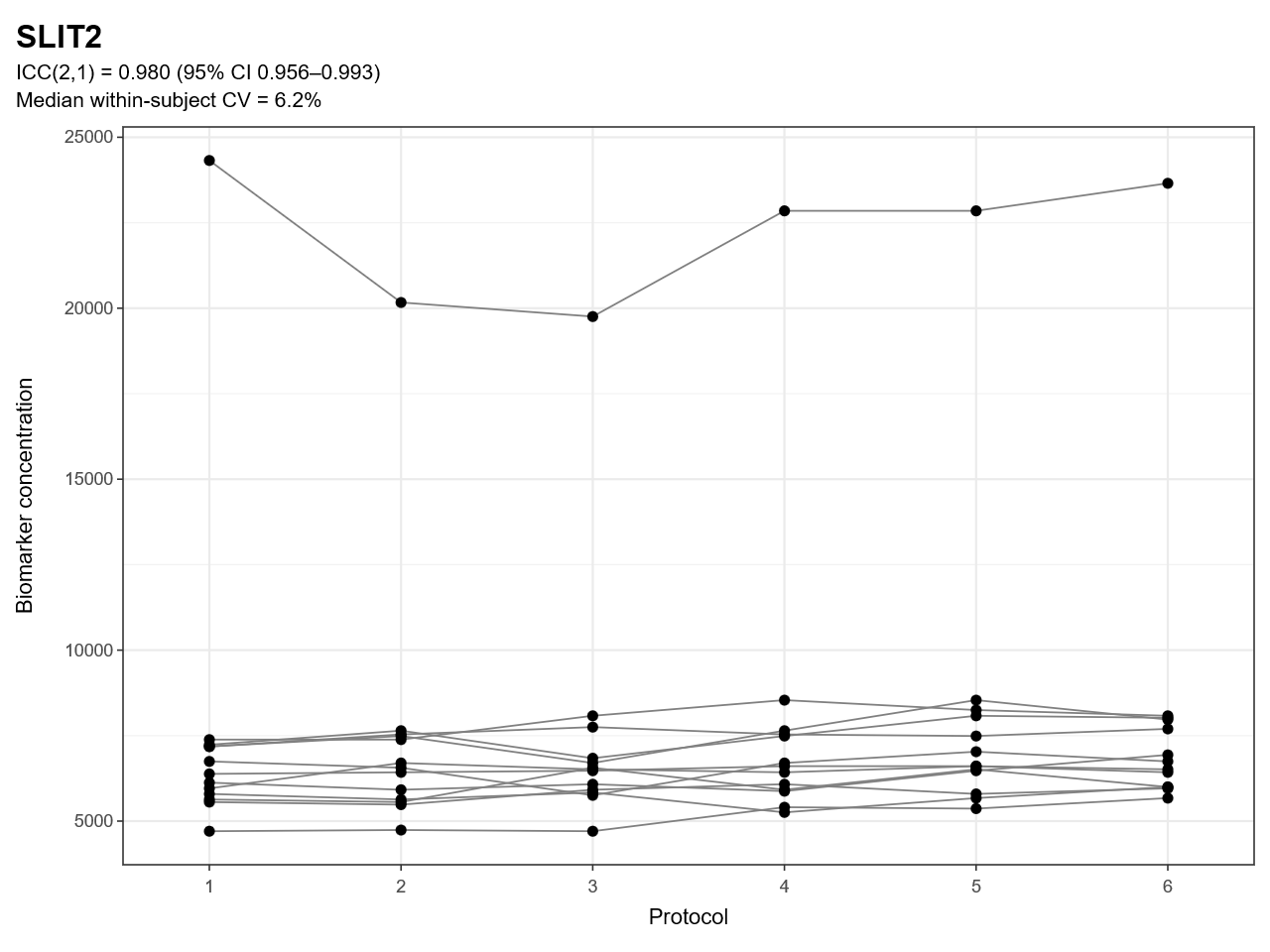

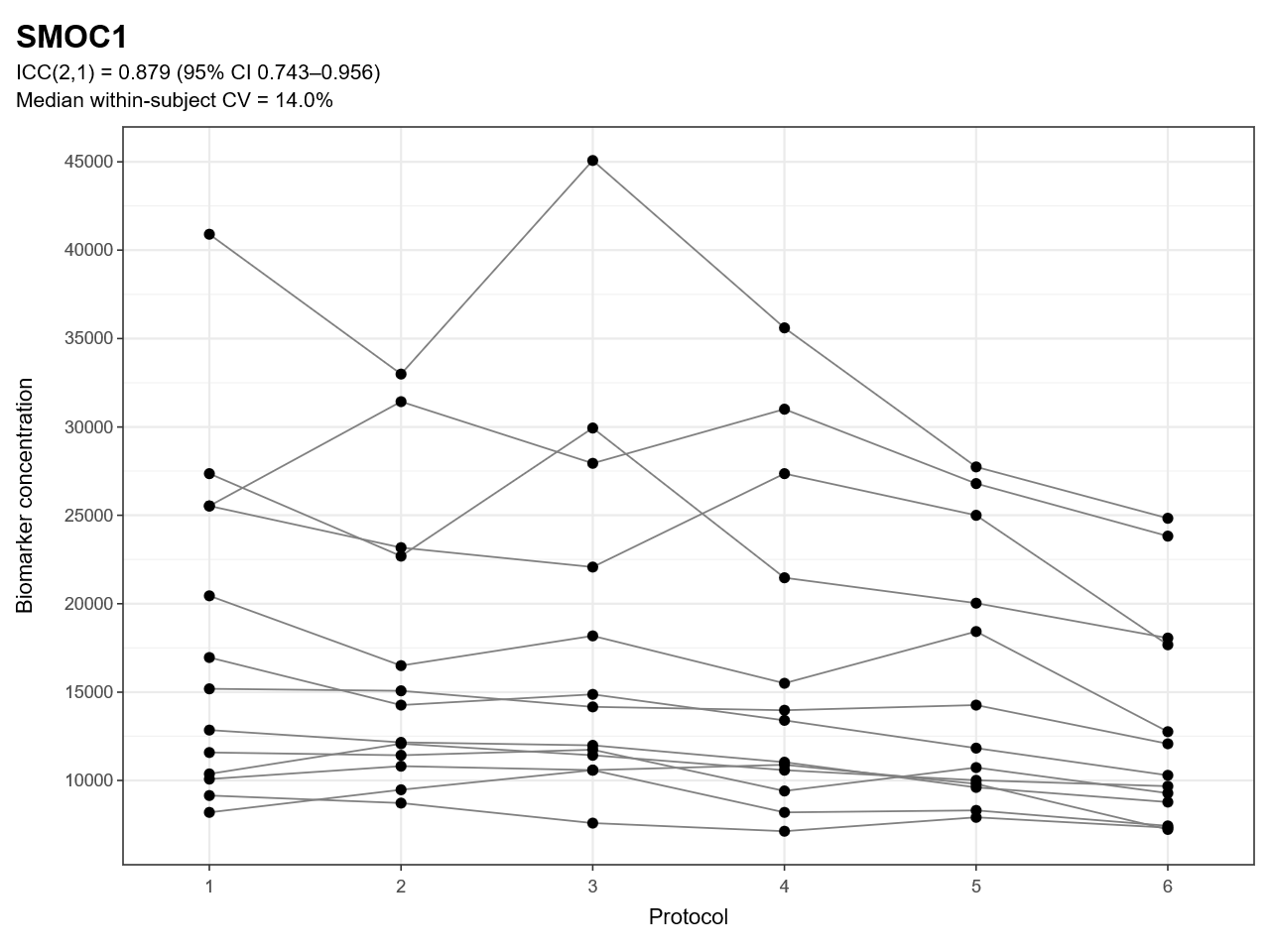

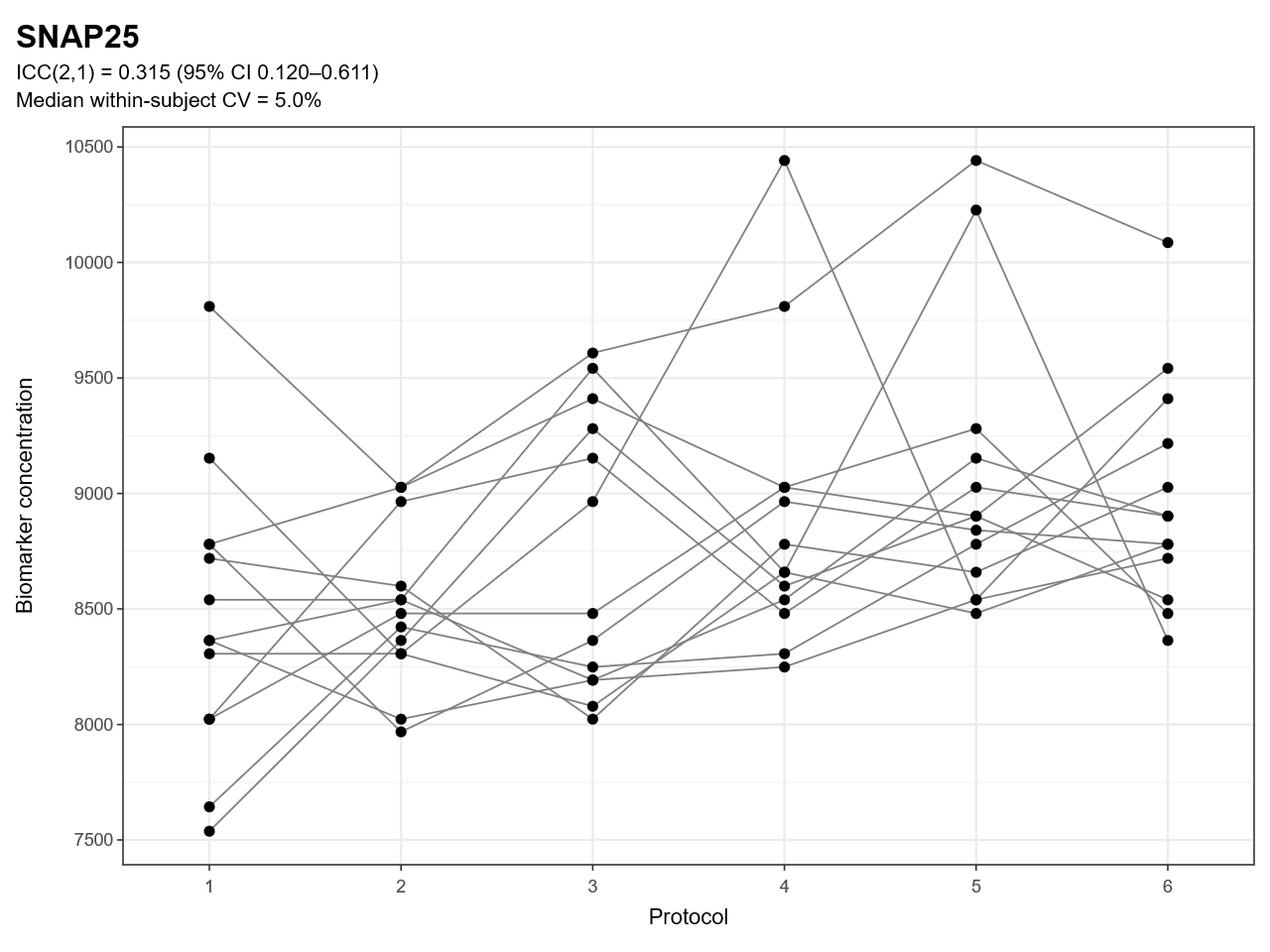

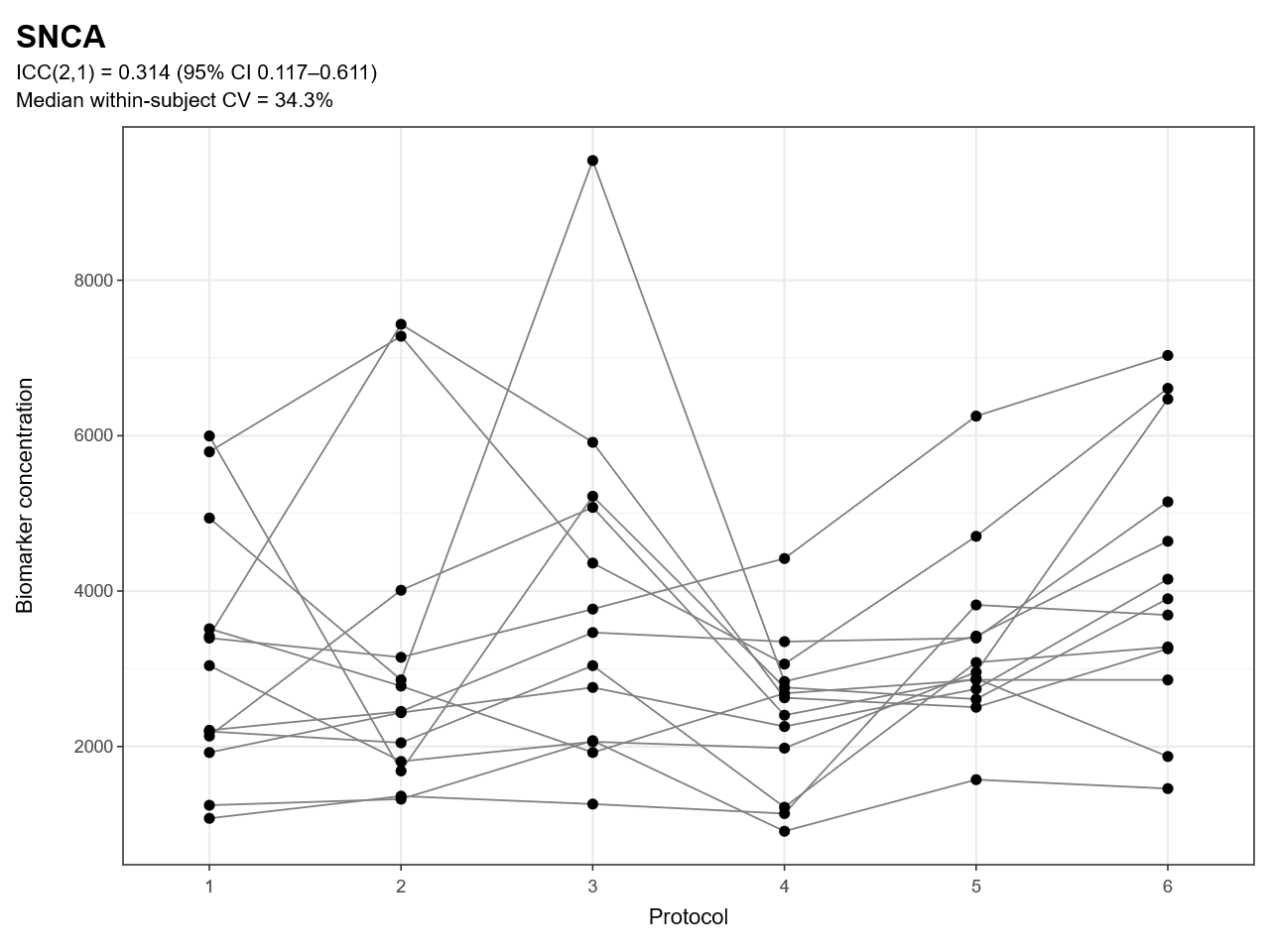

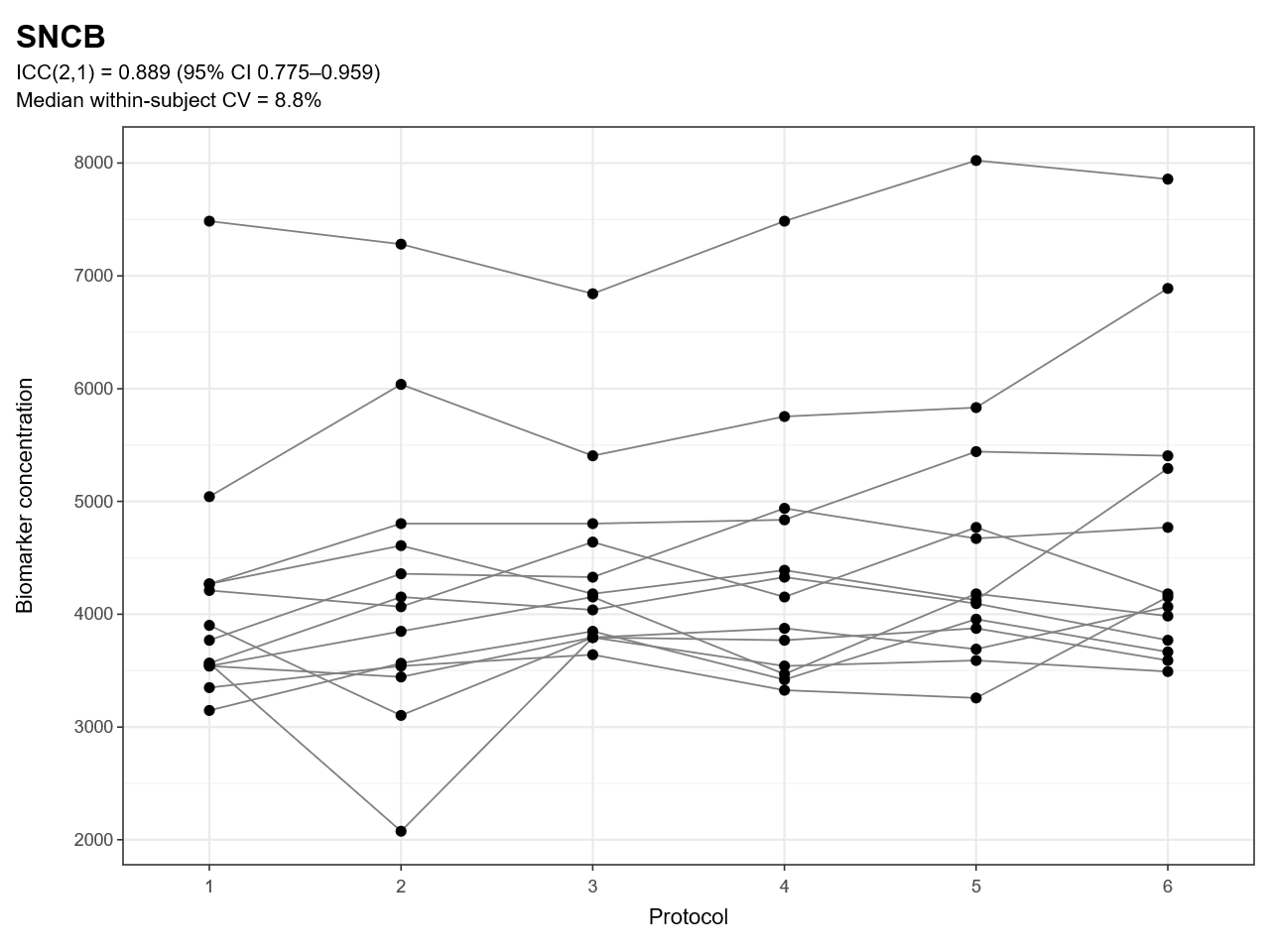

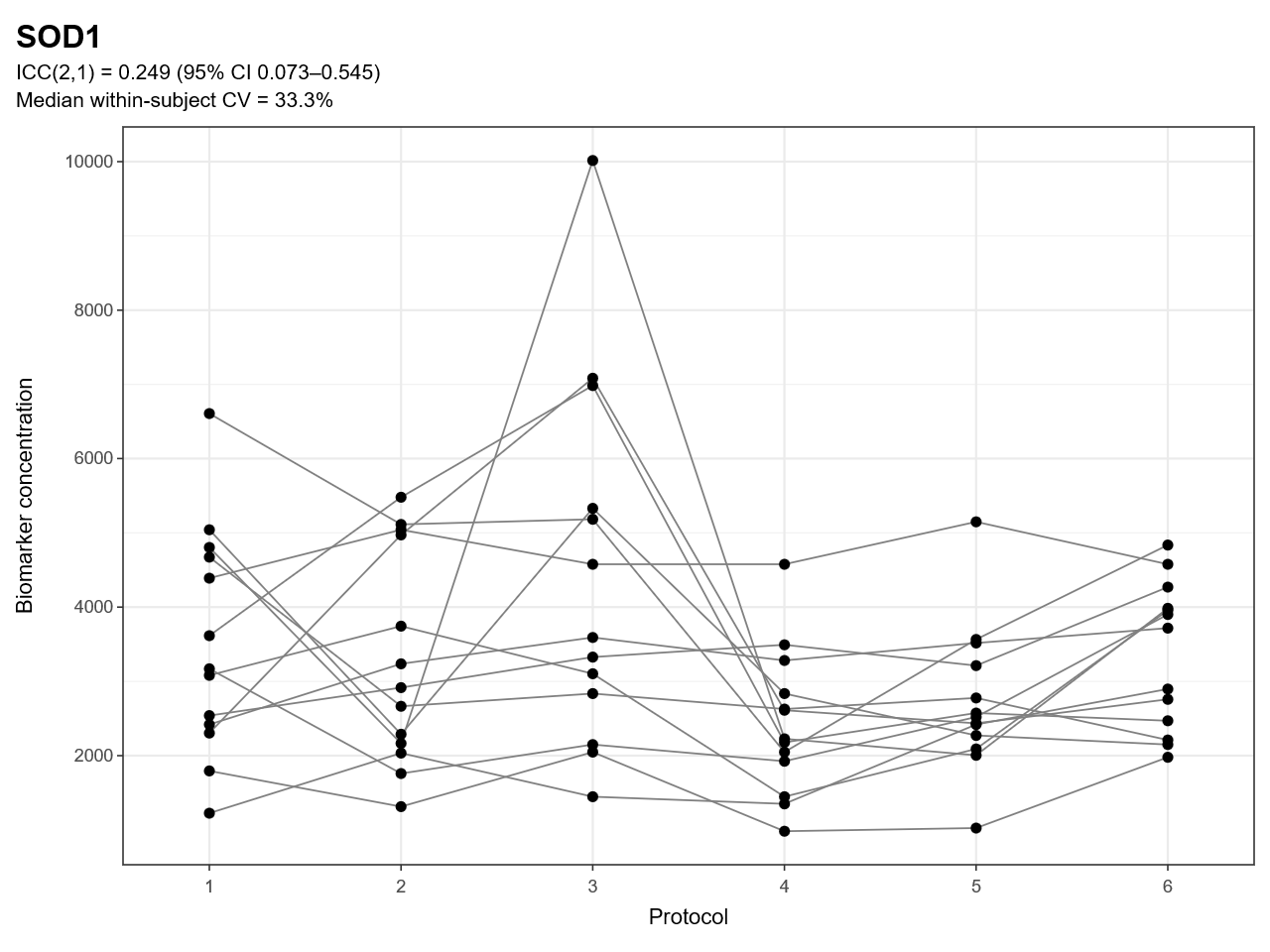

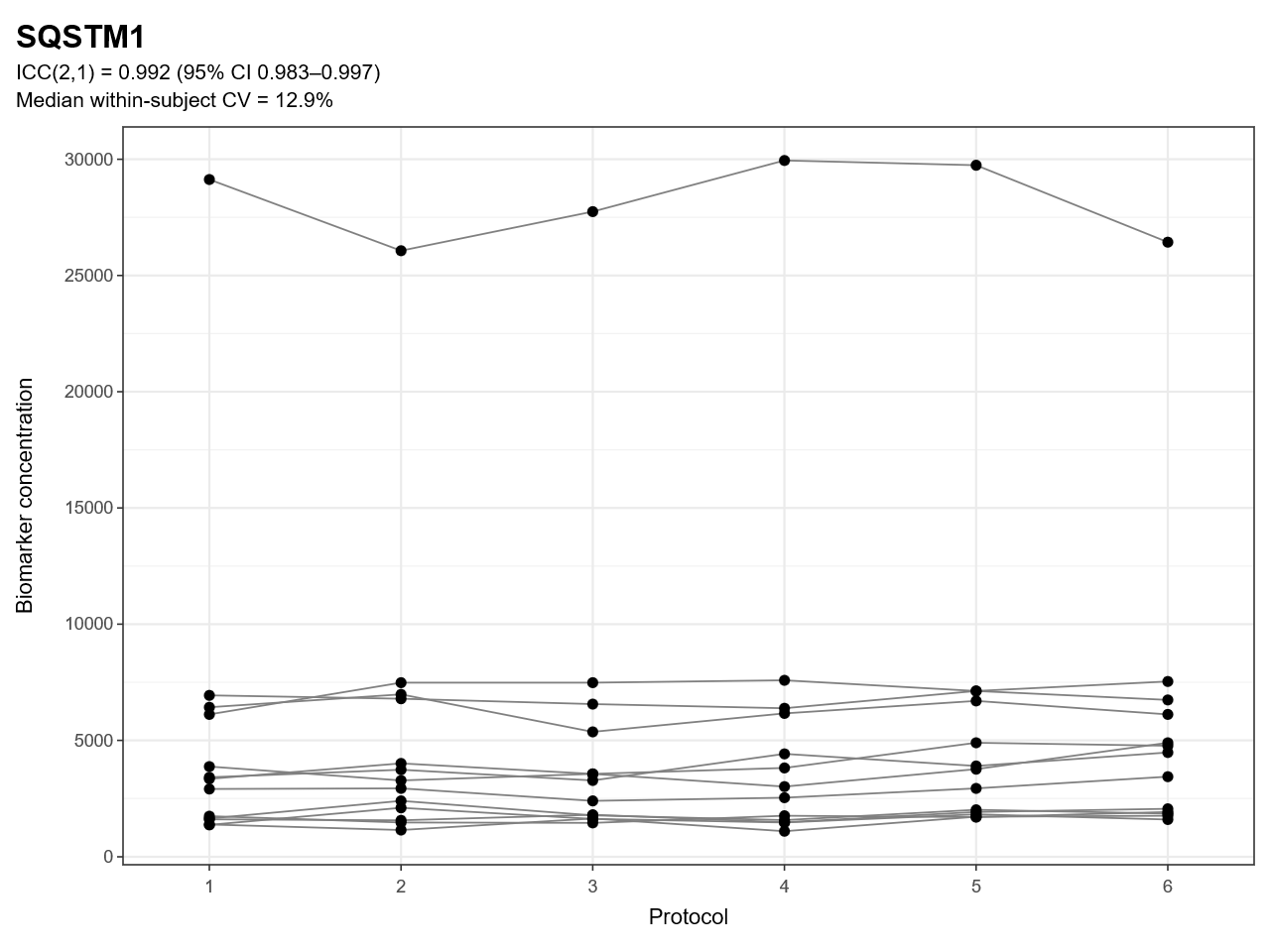

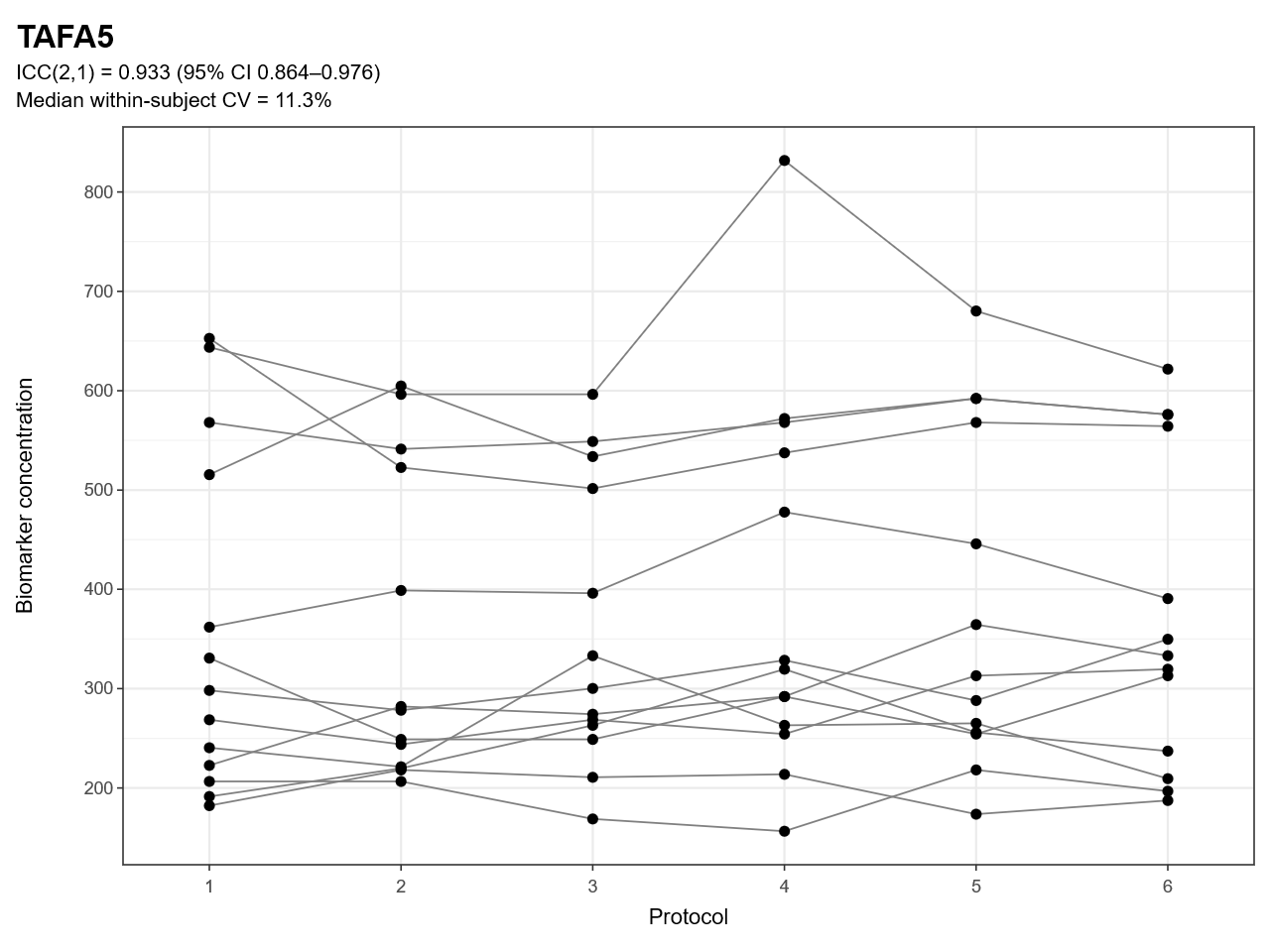

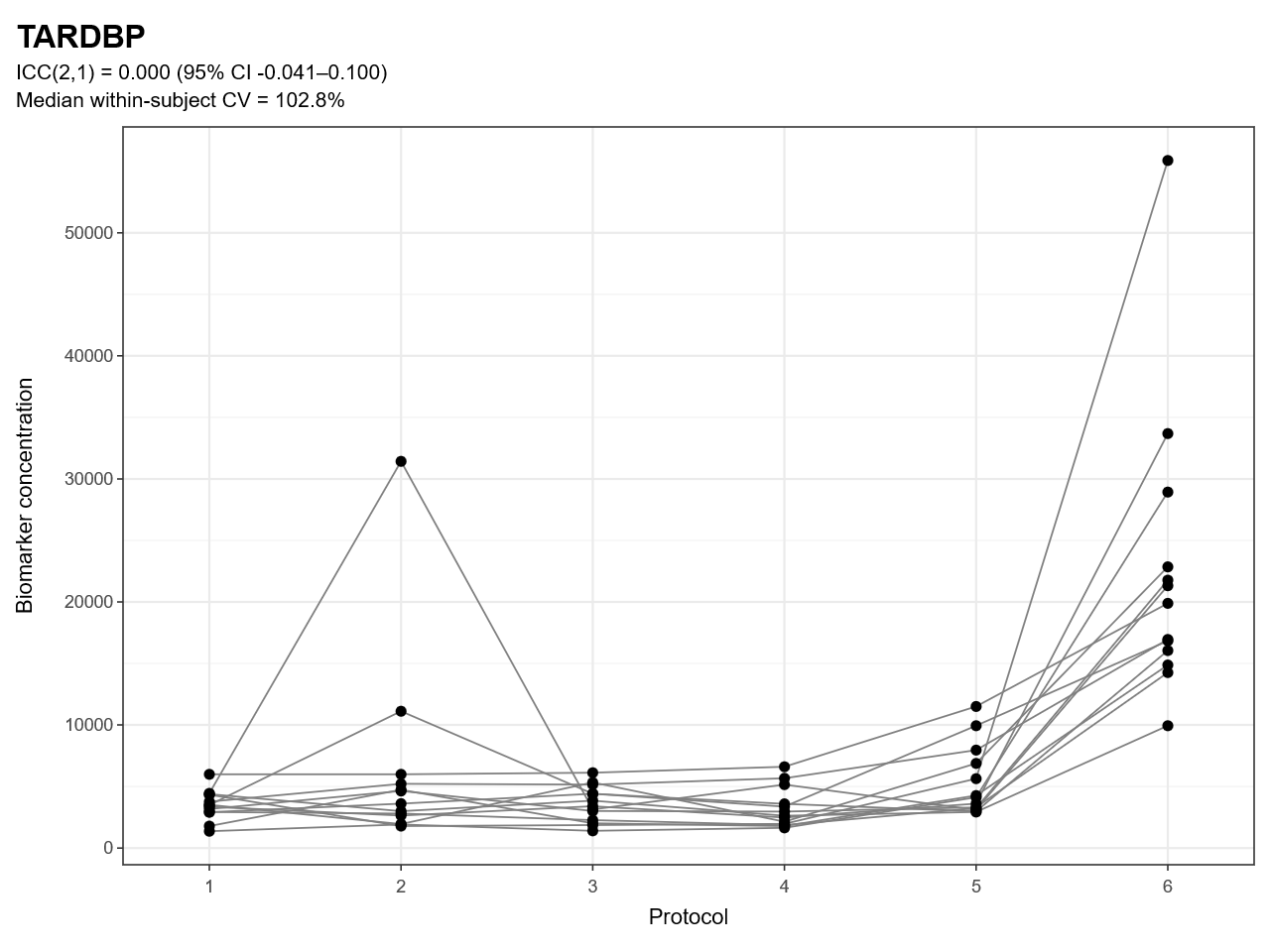

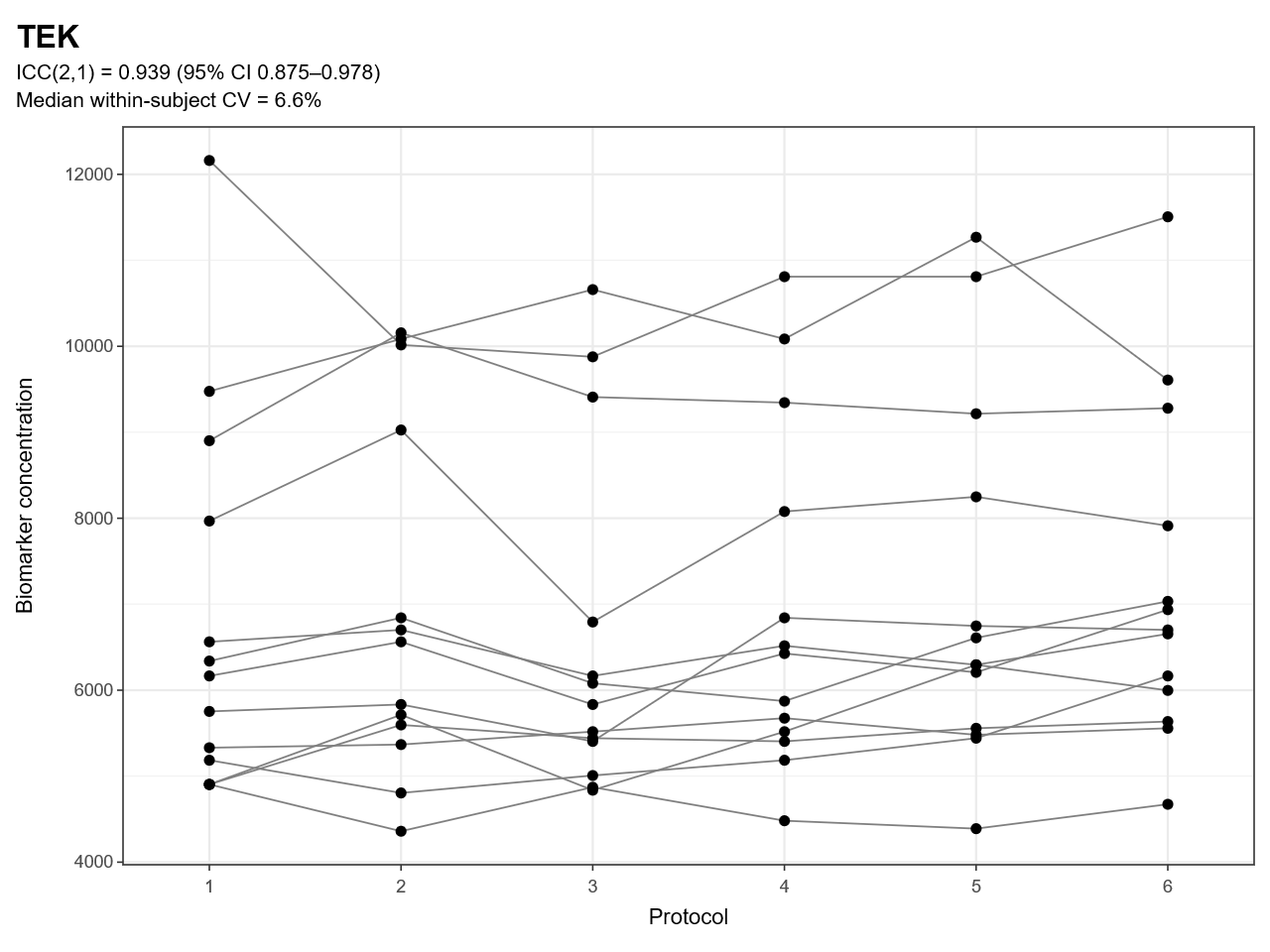

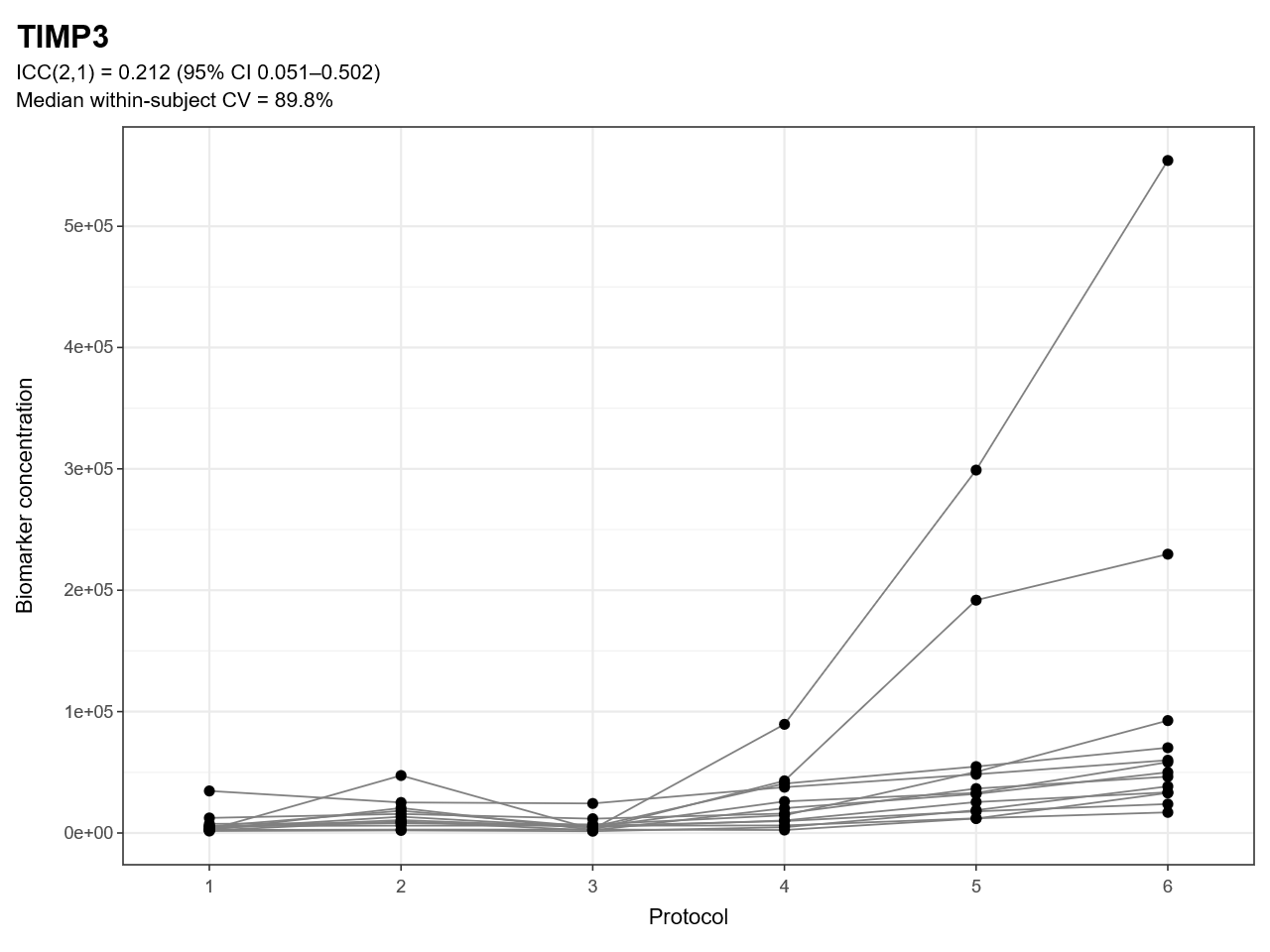

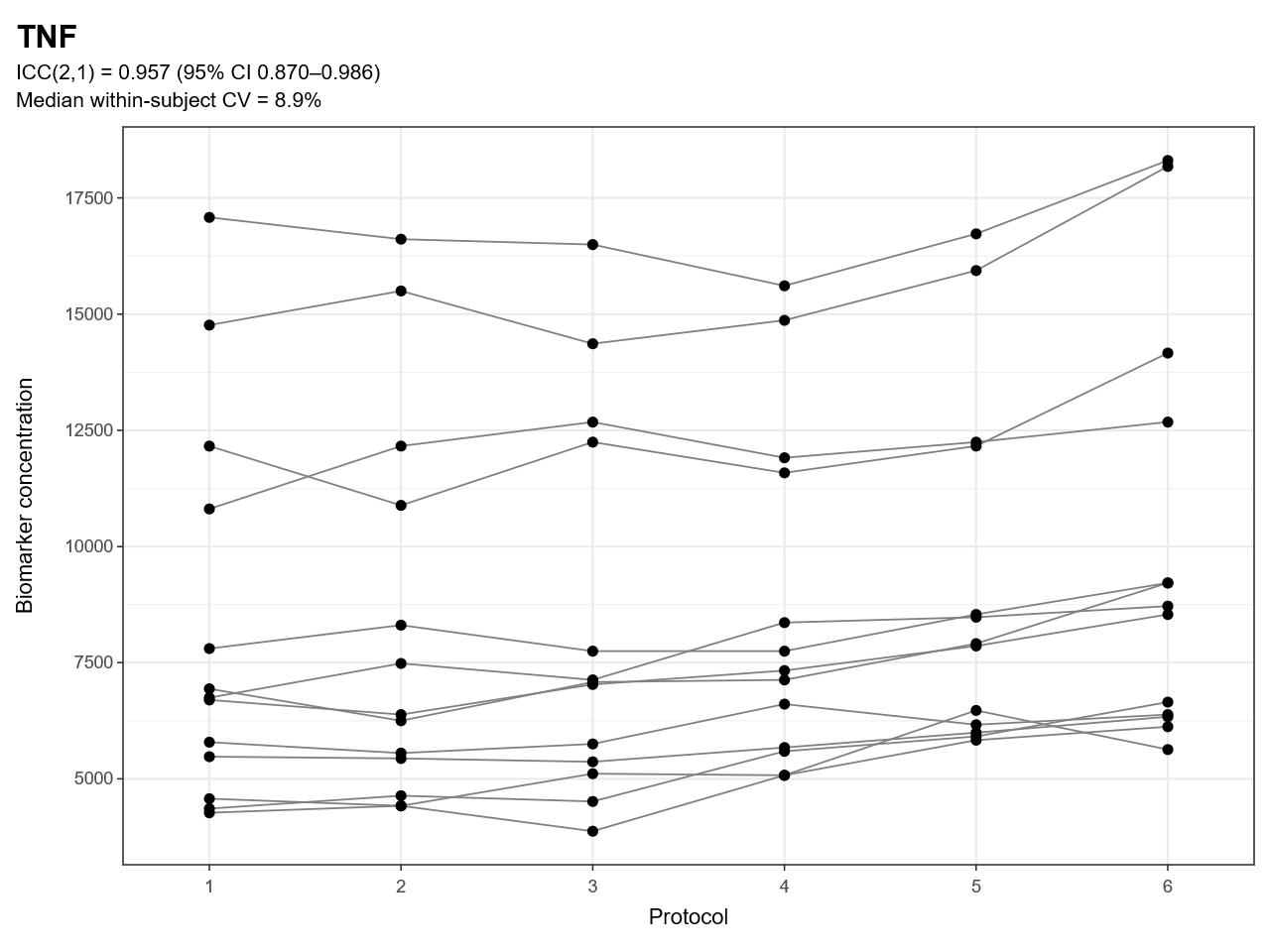

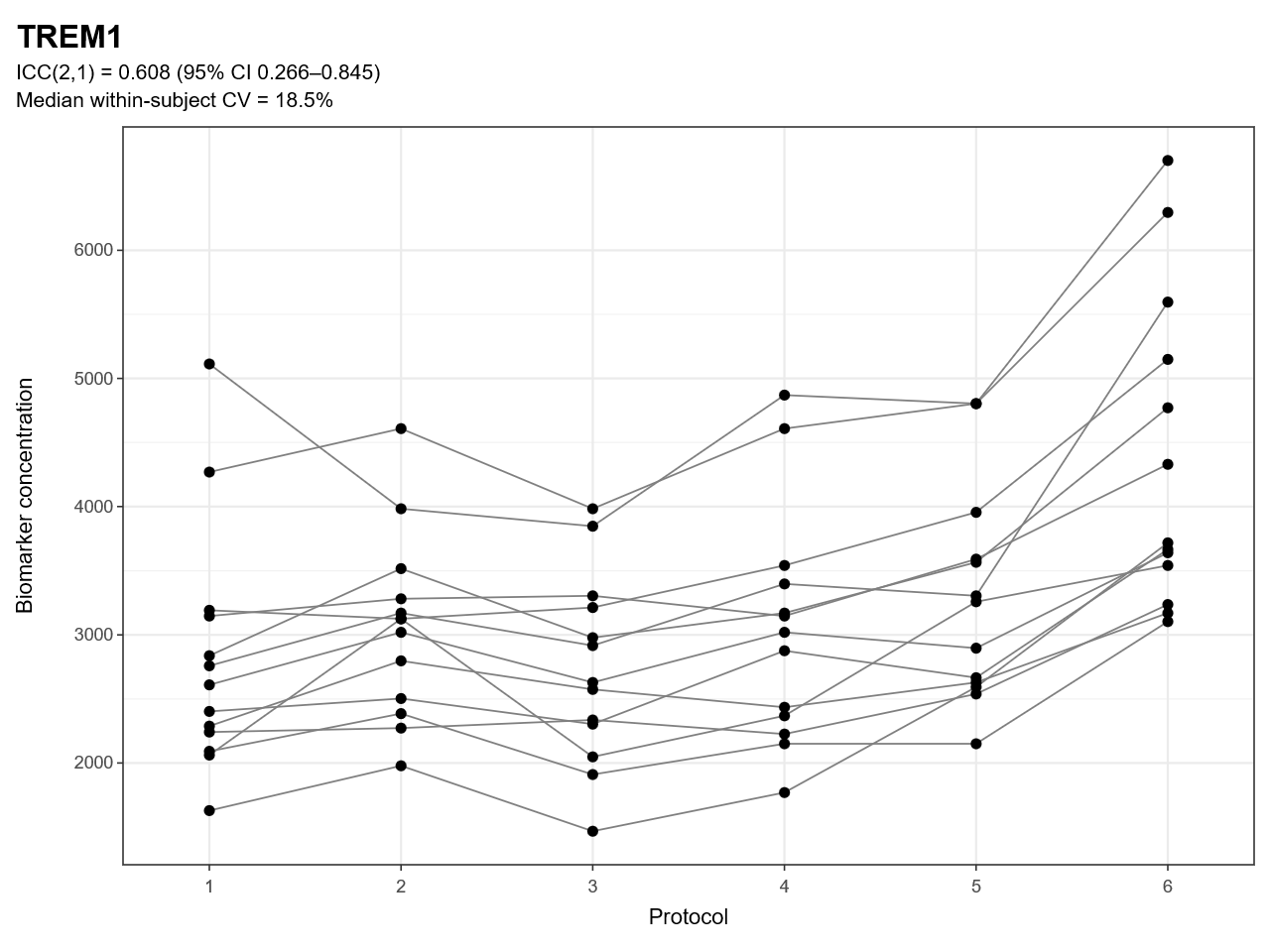

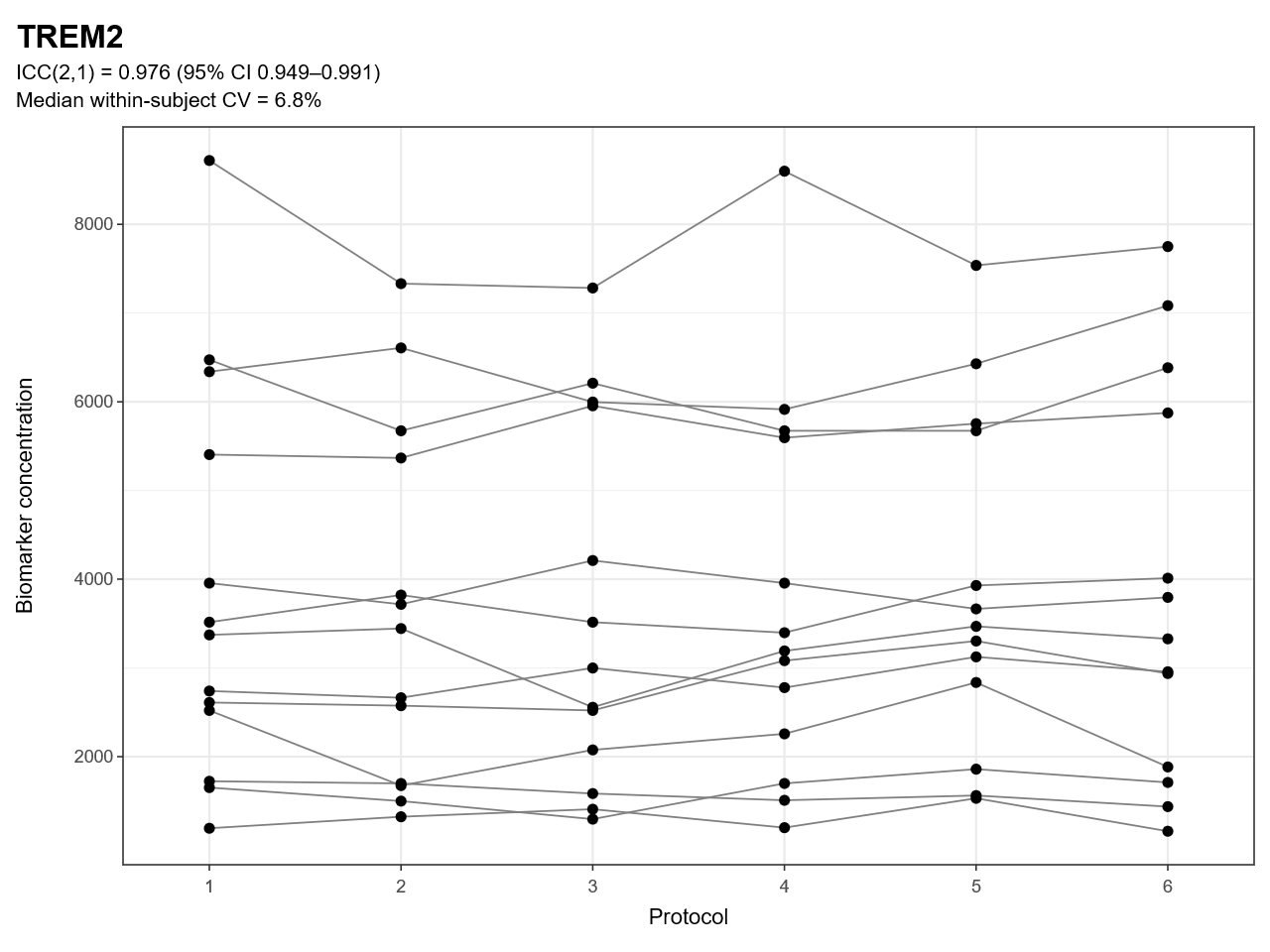

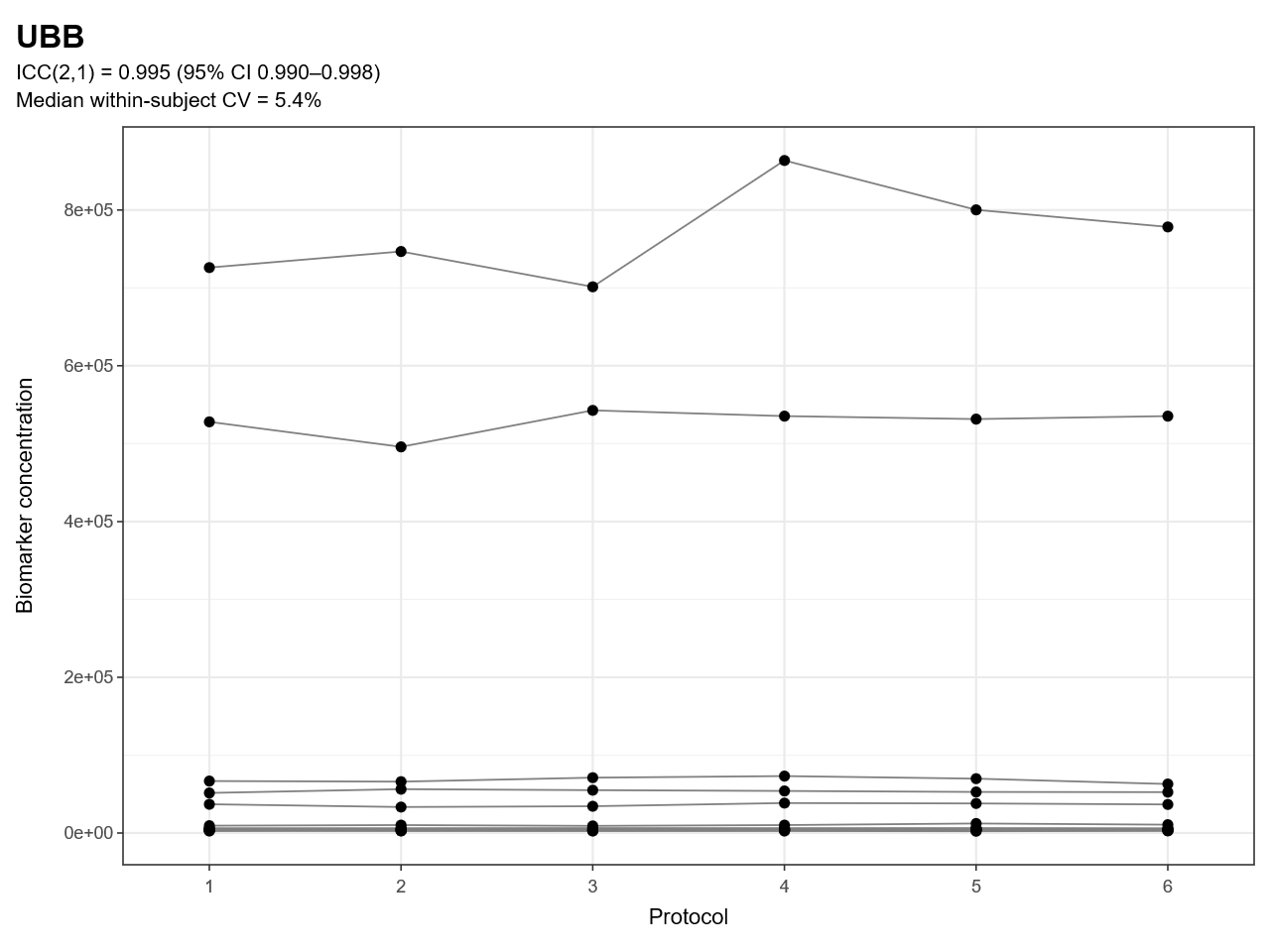

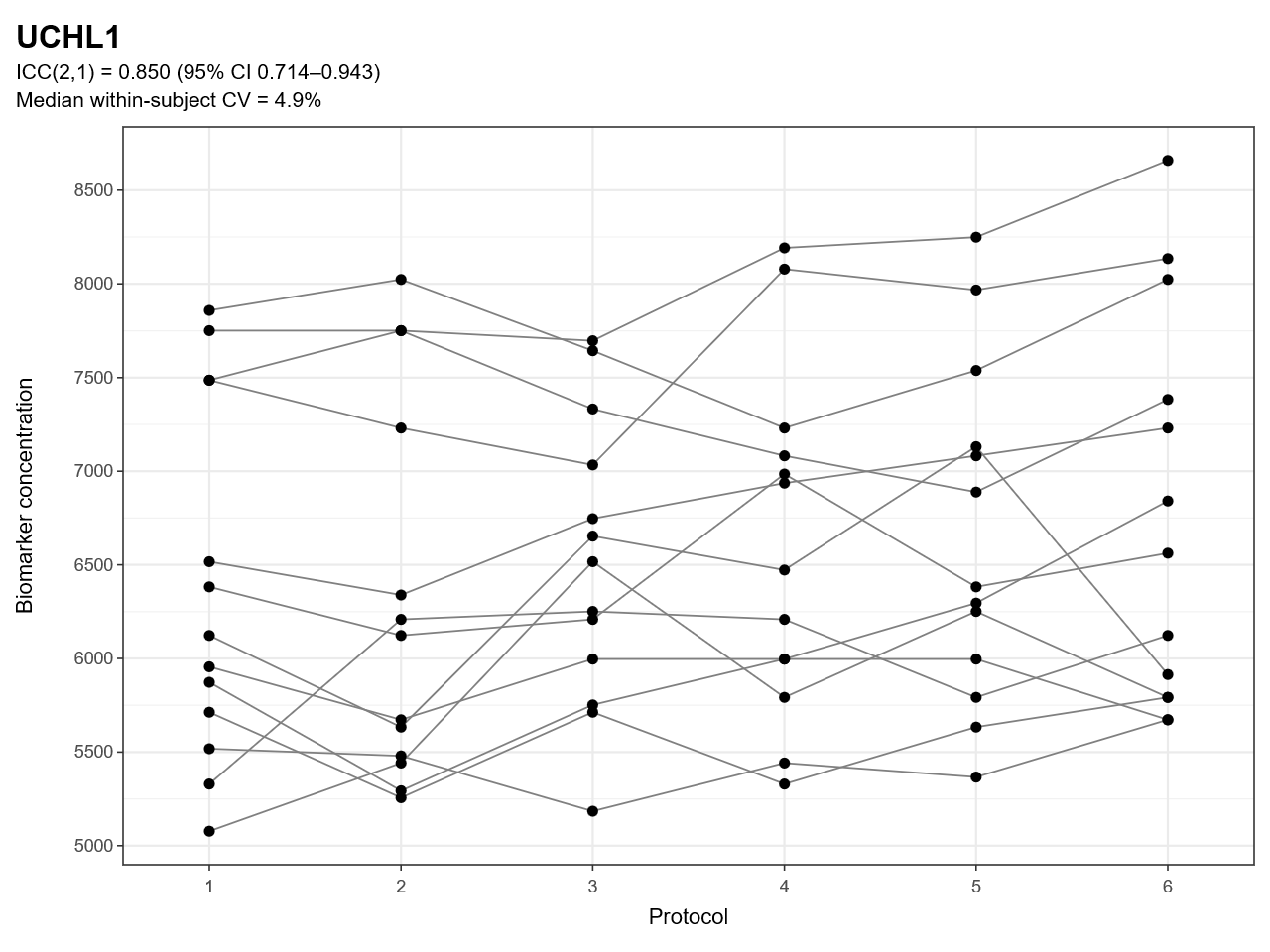

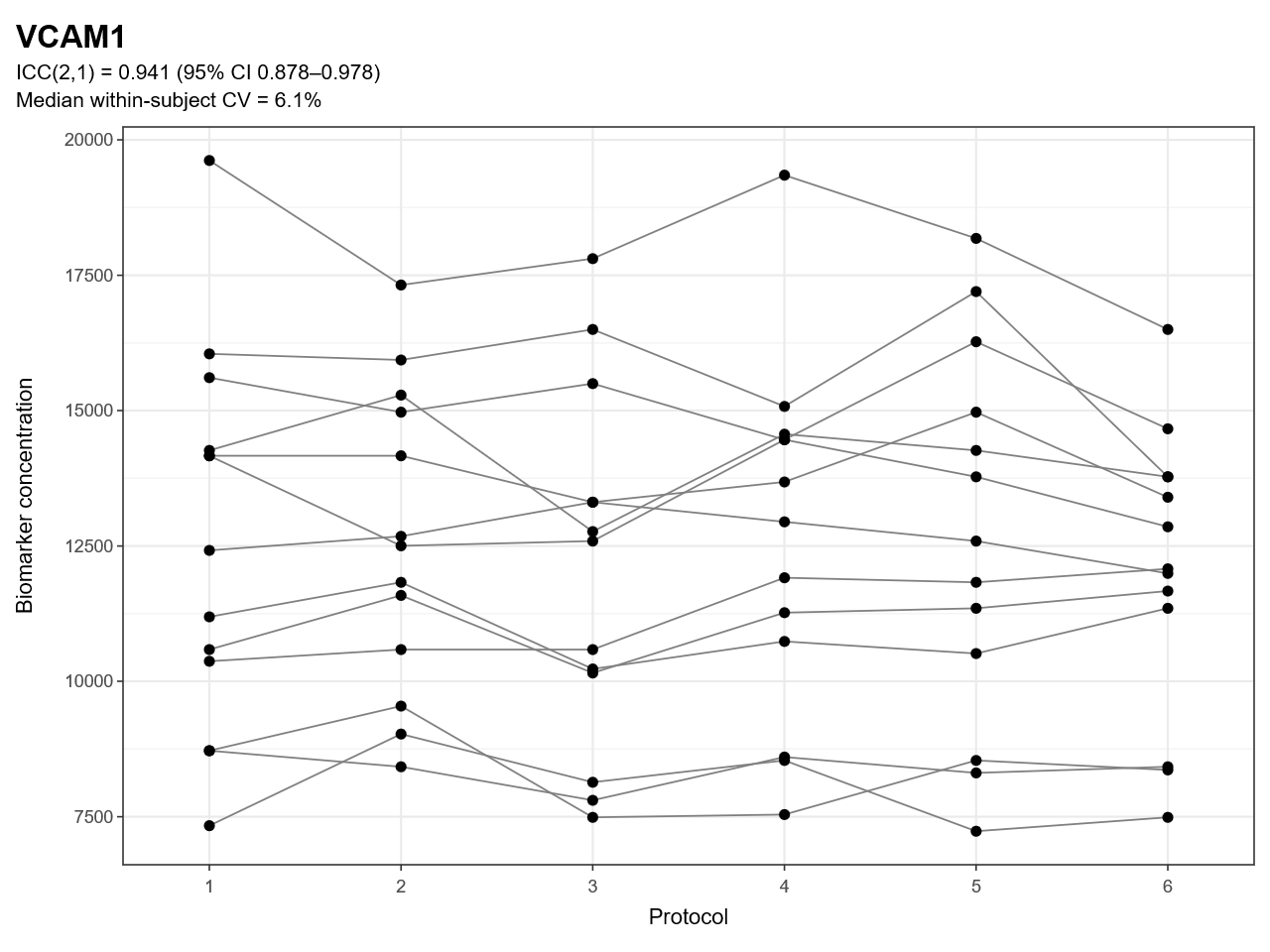

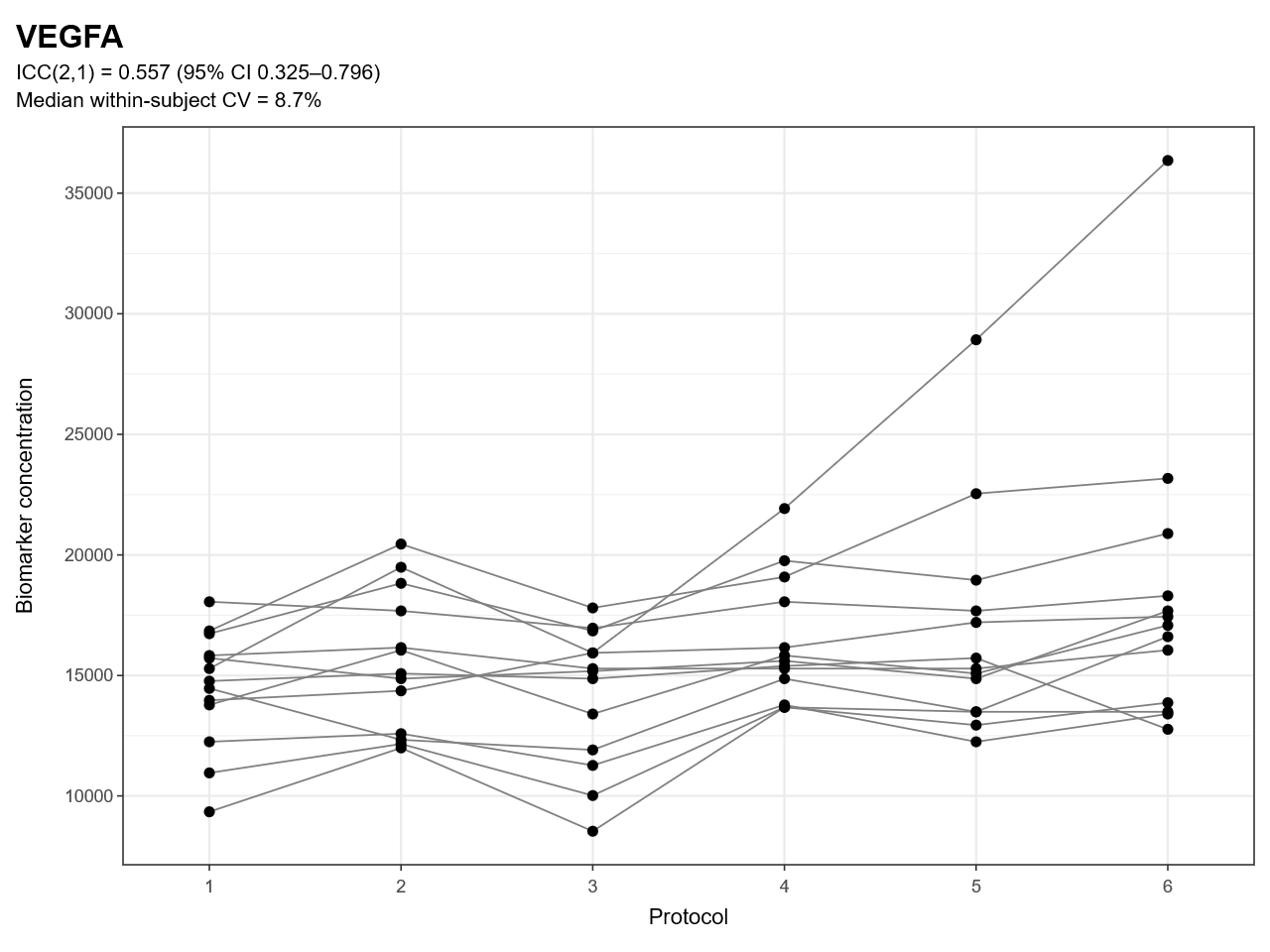

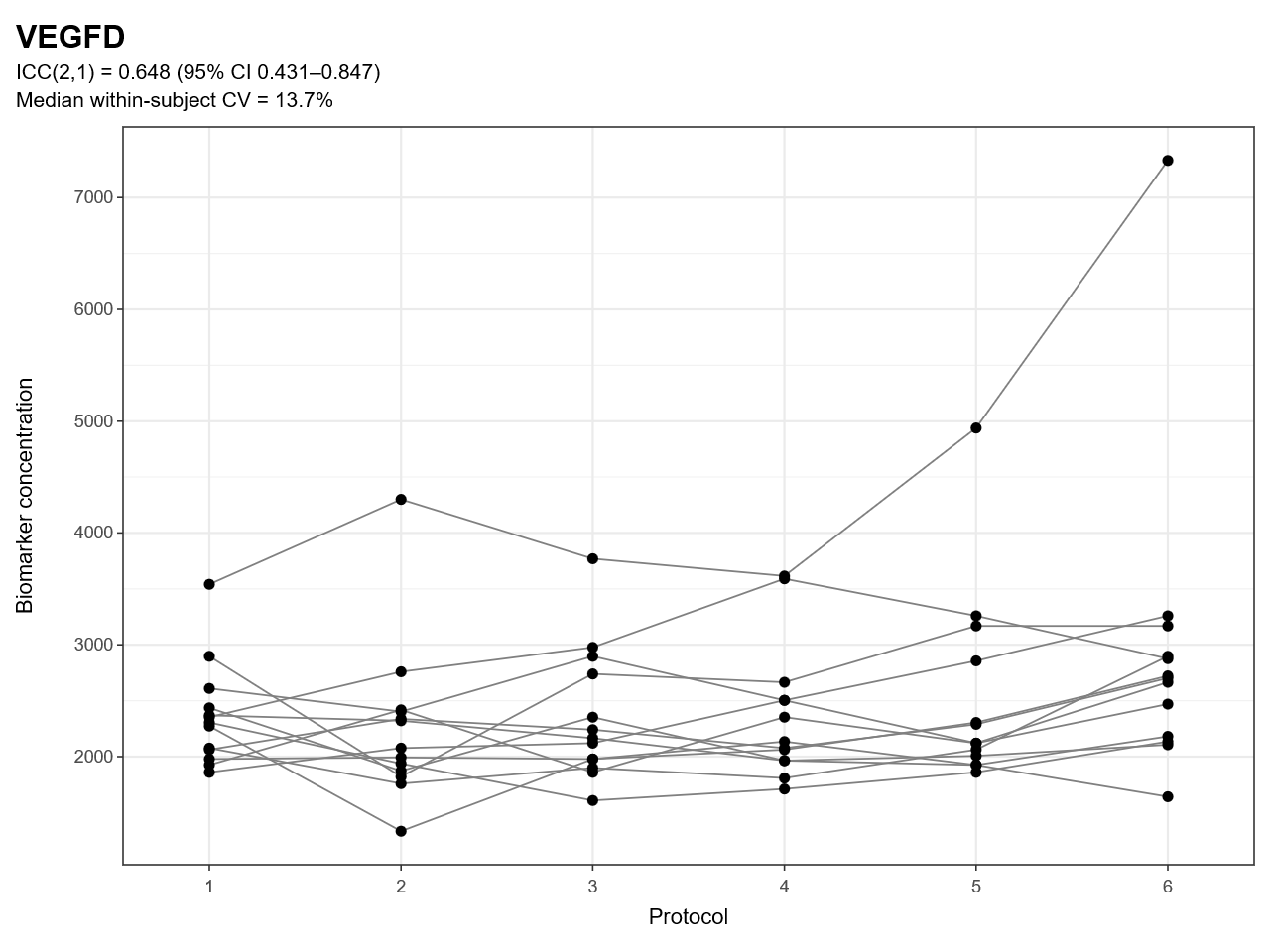

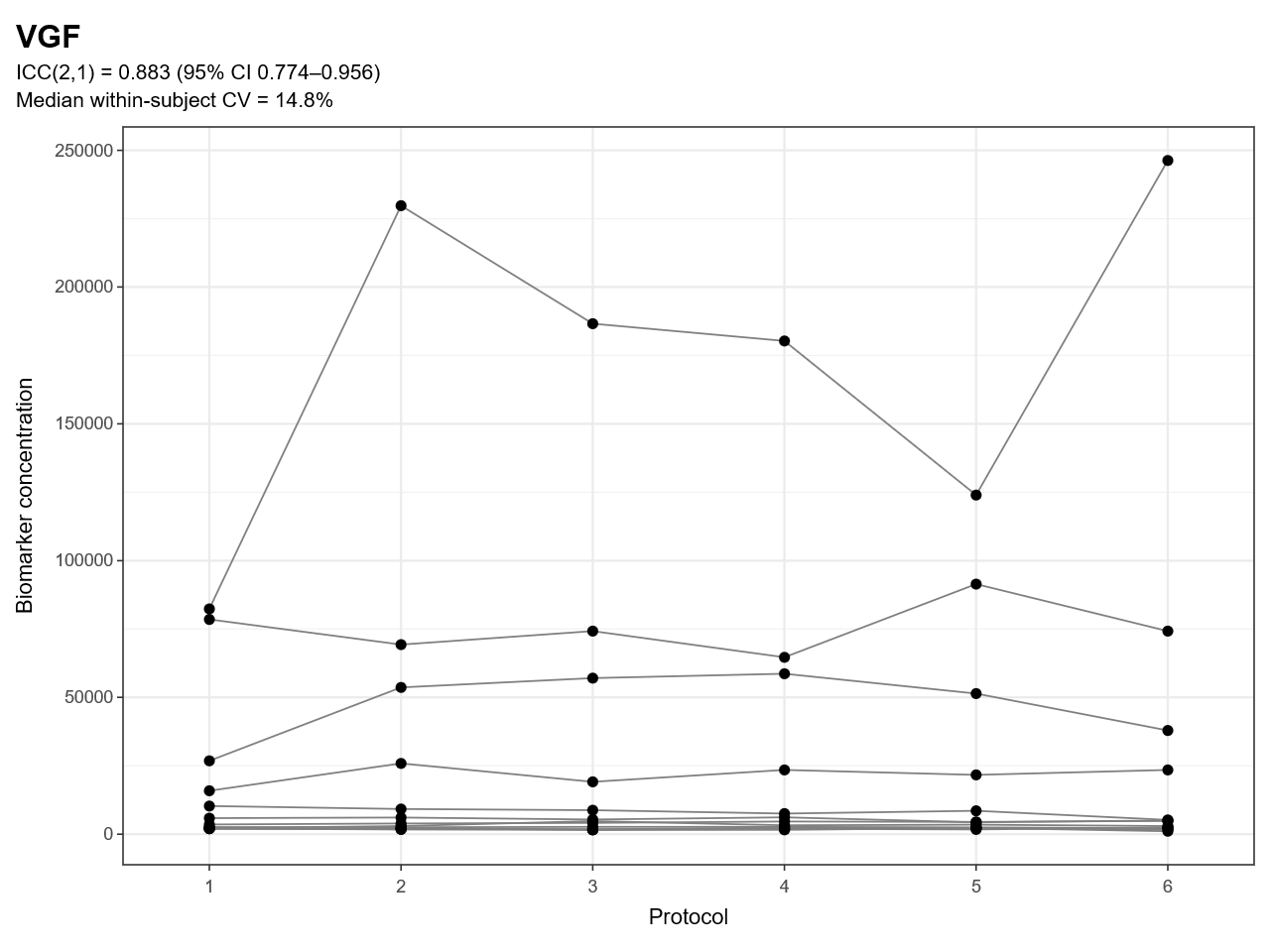

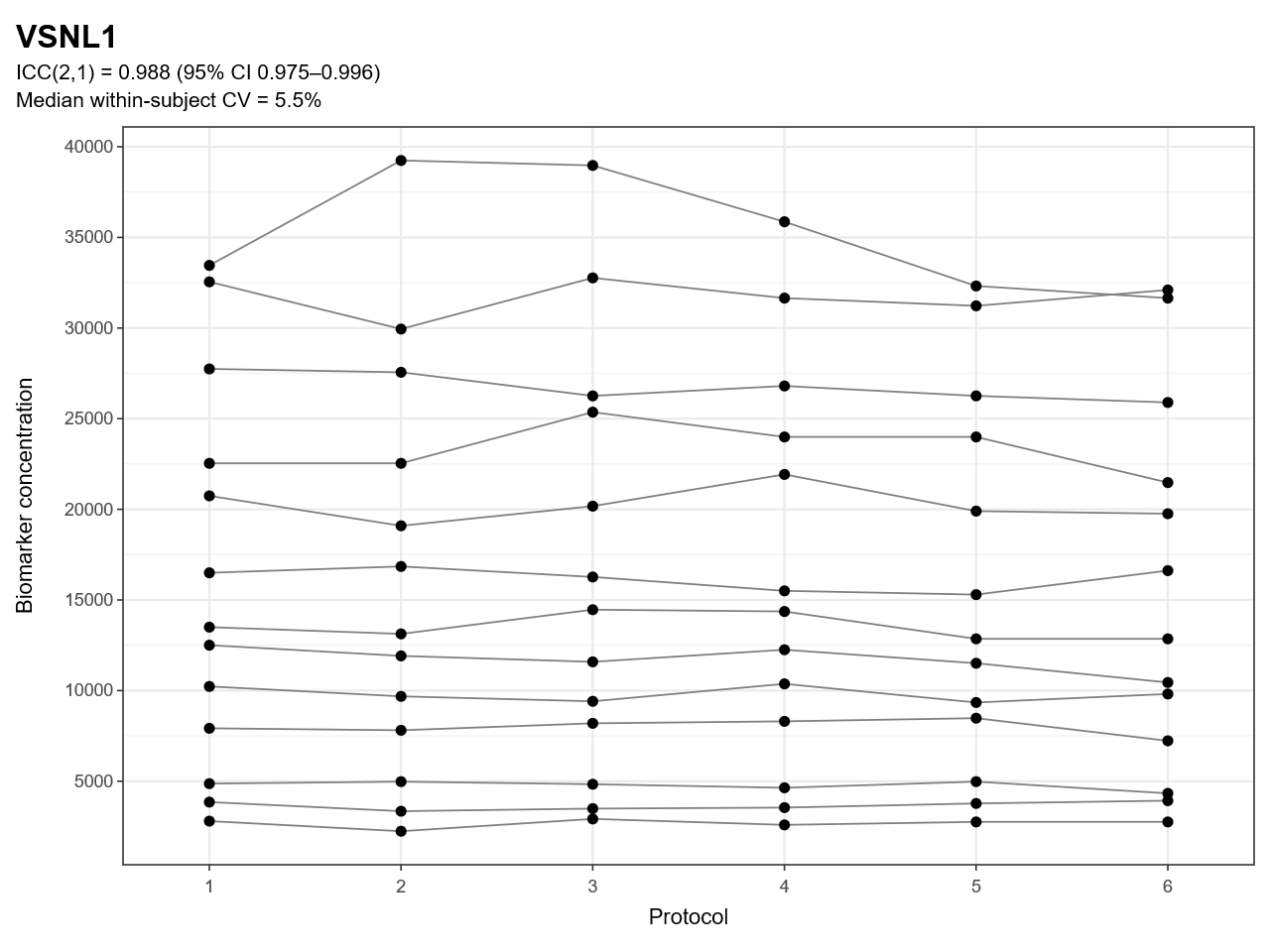

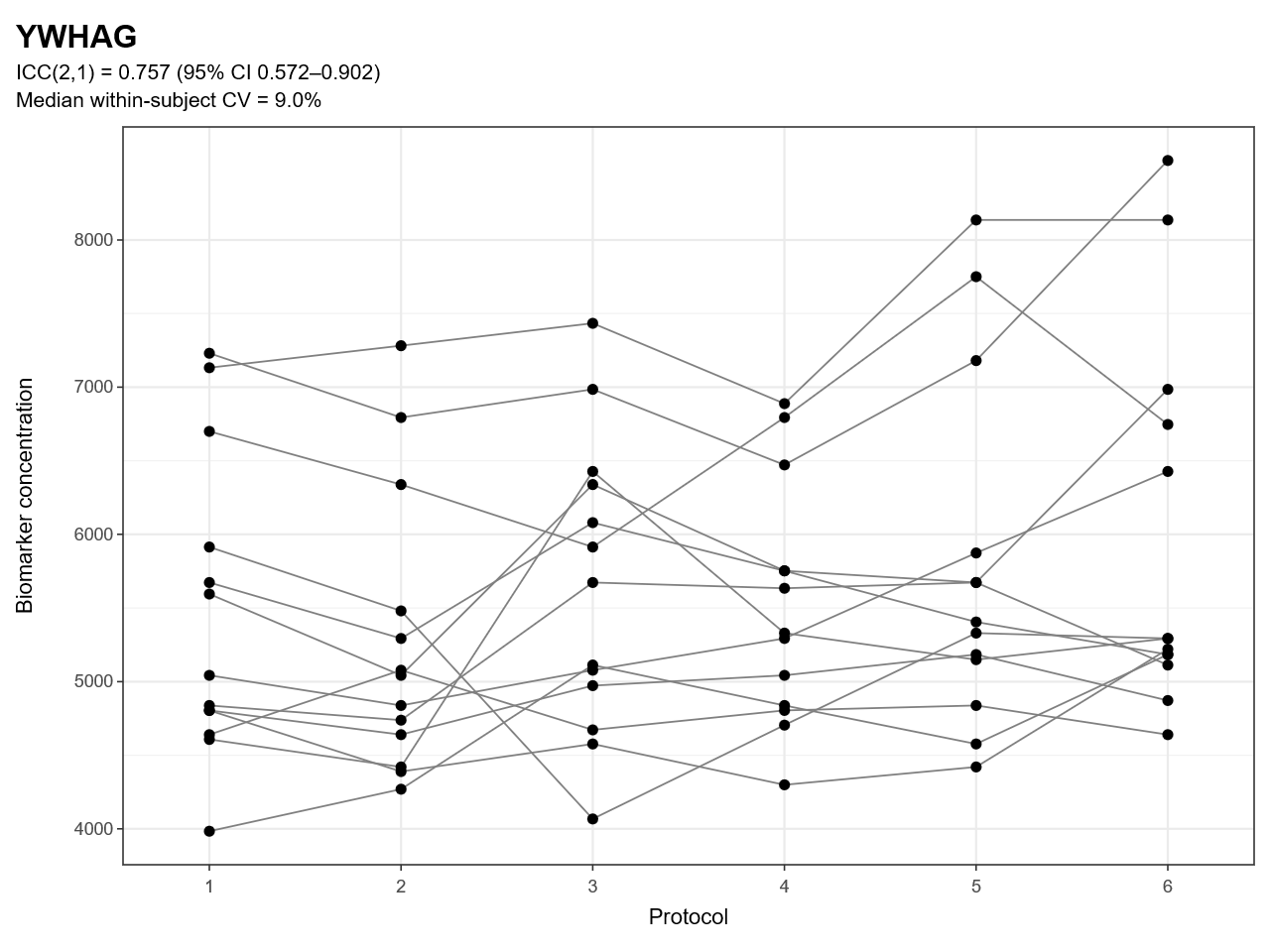

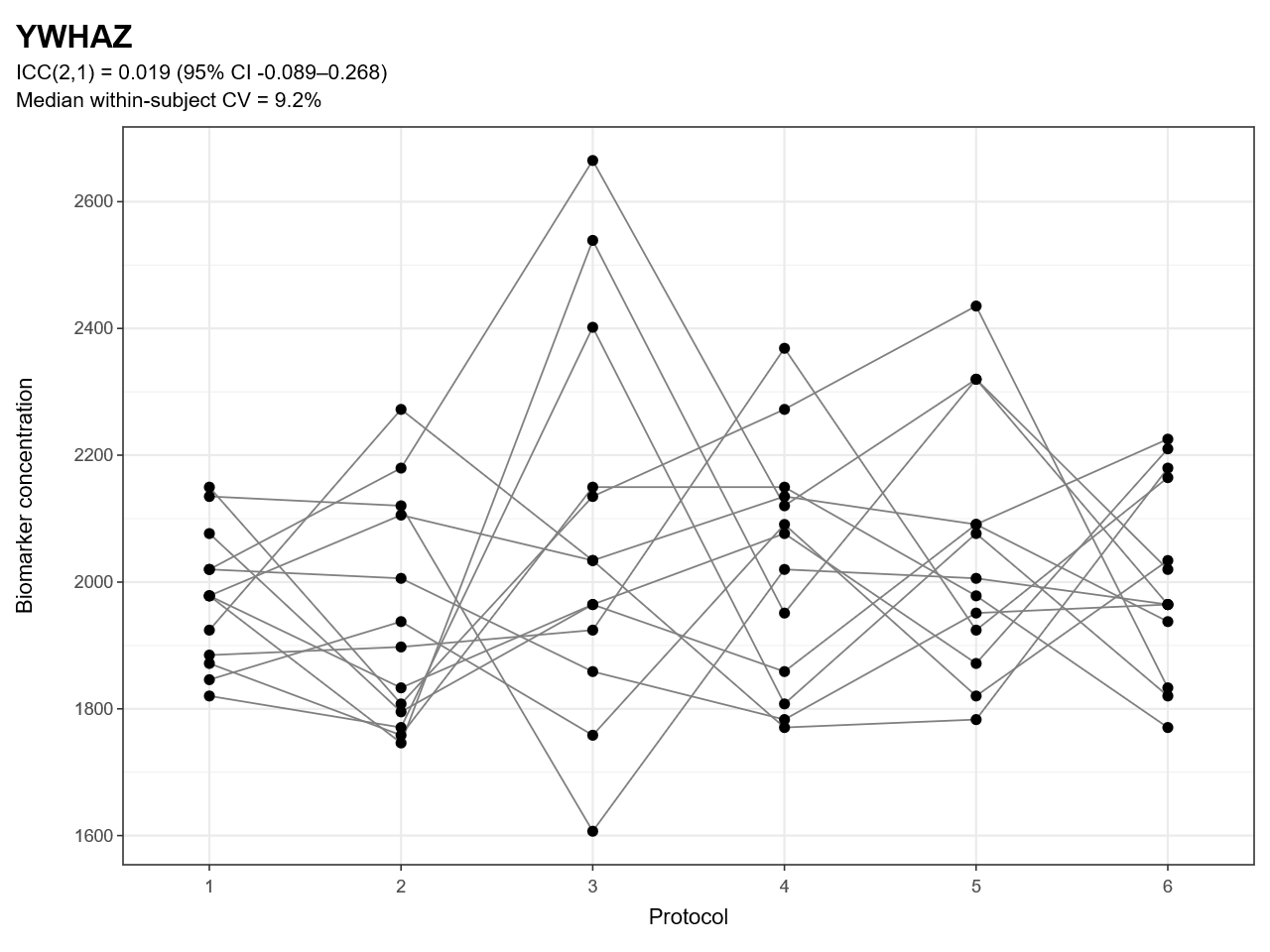

**Supplementary Figure B:** Representative graphs (here of ANXA5) demonstrating lack of stability of rank across conditions.

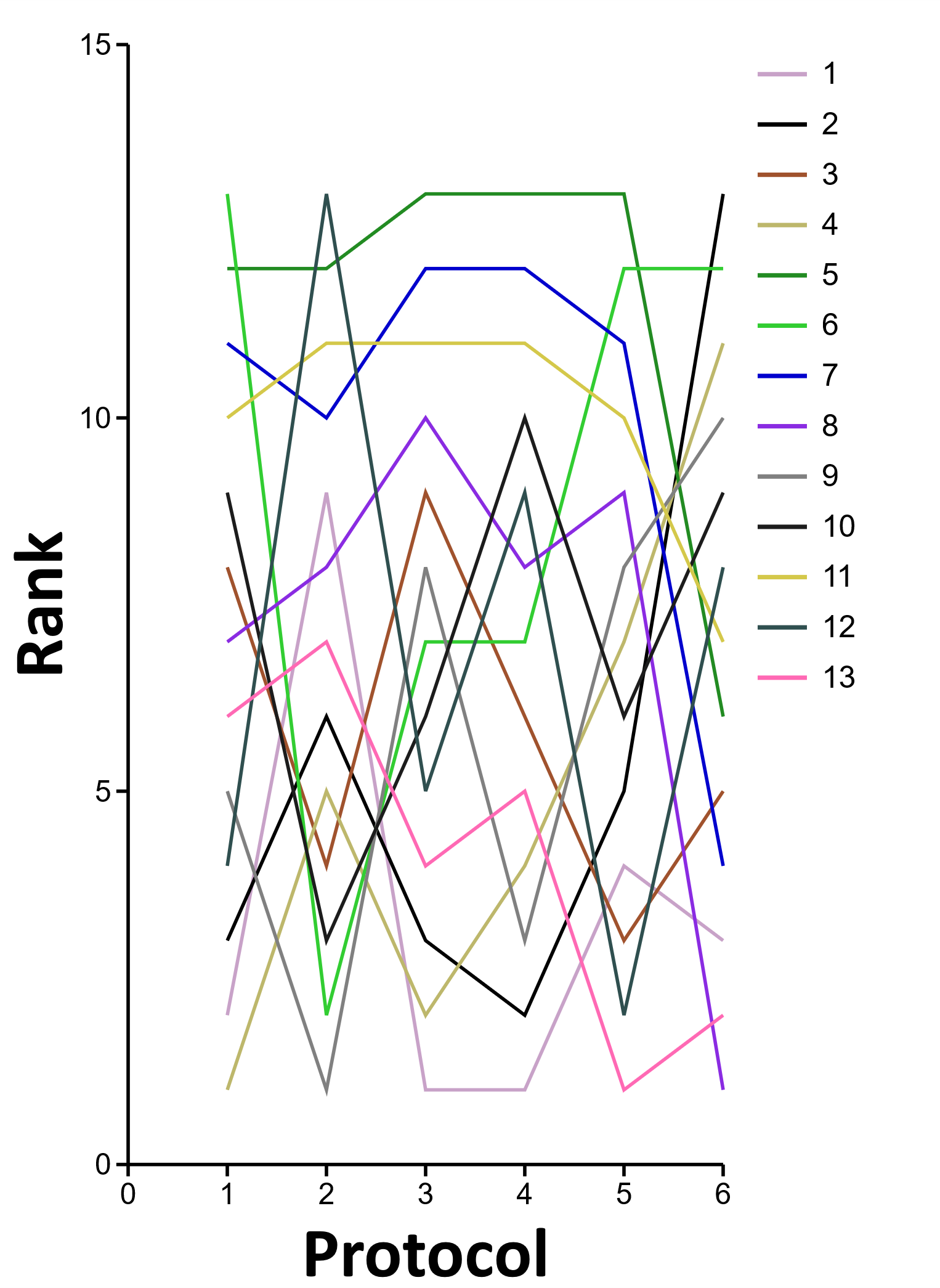

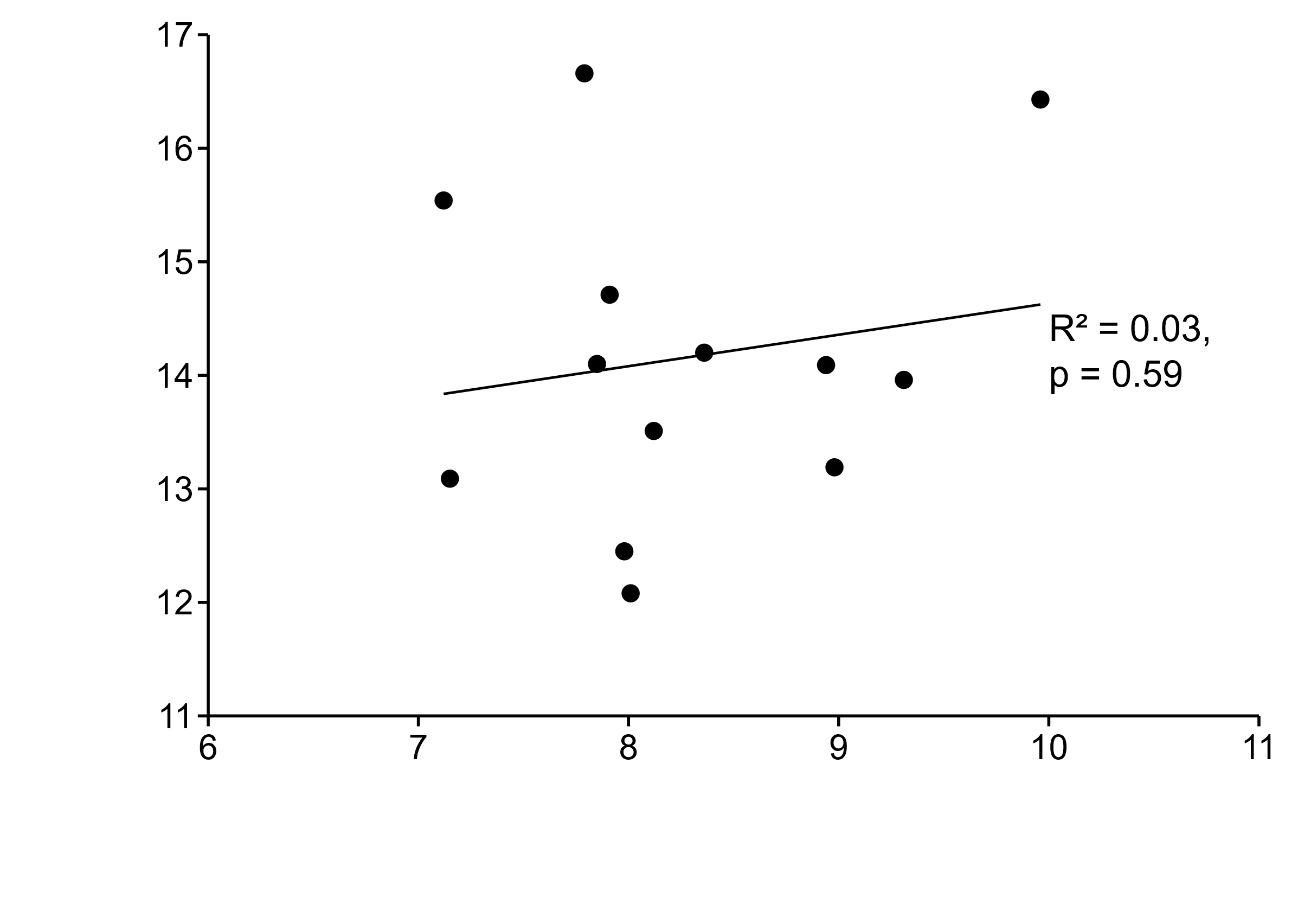

**Protocol 1 (NPQ)**

**Protocol 6 (NPQ)**

**Supplementary Table A:** Demographic details of participants

| **Subject ID** | **Sex** | **Age Group** | **Mechanism of injury** | **GCS at scene** | **ISS** |
| --- | --- | --- | --- | --- | --- |
| 1894 | M | 50-59 | RTA | 7 | 38 |
| 1895 | M | 40-49 | Fall from height | 12 | 25 |
| 1897 | M | 30-39 | RTA | 12 | 75 |
| 1899 | M | 50-59 | Fall from bike | 10 | 16 |
| 1902 | M | 10-19 | RTA | 7 | 22 |
| 1904 | M | 40-49 | High velocity trauma | 7 | 75 |
| 1905 | M | 20-29 | RTA | 3 | 75 |
| 1906 | M | 60-69 | Fall from height | 5 | 45 |
| 1908 | M | 10-19 | RTA | 7 | 25 |
| 1910 | M | 40-49 | Fall from Intoxication | 3 | 29 |
| 1912 | M | 40-49 | RTA | 3 | 38 |
| 1922 | M | 50-59 | Fall from Intoxication | 11 | 14 |
| 1924 | M | 50-59 | Fall from Intoxication | 12 | 75 |

**Supplementary Table B:** ICC and %CV for variability across all conditions for all proteins (anti-logged data)

| **Protein** | **UniProt ID** | **ICC** | **ICC Interpretation** | **%CV** |
| --- | --- | --- | --- | --- |
| ACHE | P22303 | 0.93 | Excellent | 10 |
| AGRN | O00468 | 0.90 | Good | 6 |
| Aß38 | P05067 | 0.14 | Poor | 66 |
| Aß40 | P05067 | 0.50 | Poor | 28 |
| Aß42 | P05067 | 0.61 | Moderate | 18 |
| ANXA5 | P08758 | 0.00 | Poor | 210 |
| APOE | P02649 | 0.94 | Excellent | 12 |
| APOE4 | P02649 | 0.99 | Excellent | 35 |
| ARSA | P15289 | 0.60 | Moderate | 37 |
| BACE1 | P56817 | 0.96 | Excellent | 8 |
| BASP1 | P80723 | 0.99 | Excellent | 8 |
| BD-MAPT | P10636 | 0.98 | Excellent | 6 |
| BDNF | P23560 | 0.16 | Poor | 118 |
| BD-pTau-181 | P10636 | 0.98 | Excellent | 7 |
| BD-pTau-217 | P10636 | 0.90 | Good | 8 |
| BD-pTau-231 | P10636 | 0.89 | Good | 4 |
| CALB2 | P22676 | 0.79 | Good | 22 |
| CCL11 | P51671 | 0.97 | Excellent | 8 |
| CCL13 | Q99616 | 0.81 | Good | 22 |
| CCL17 | Q92583 | 0.39 | Poor | 52 |
| CCL2 | P13500 | 0.94 | Excellent | 22 |
| CCL22 | O00626 | 0.95 | Excellent | 11 |
| CCL26 | Q9Y258 | 0.43 | Poor | 37 |
| CCL3 | P10147 | 0.97 | Excellent | 10 |
| CCL4 | P13236 | 0.99 | Excellent | 15 |
| CD40LG | P29965 | 0.06 | Poor | 162 |
| CD63 | P08962 | 0.99 | Excellent | 7 |
| CHI3L1 | P36222 | 0.98 | Excellent | 8 |
| CHIT1 | Q13231 | 0.92 | Excellent | 14 |
| CNTN2 | Q02246 | 0.79 | Good | 19 |
| CRH | P06850 | 0.93 | Excellent | 17 |
| CRP | P02741 | 0.89 | Good | 15 |
| CSF2 | P04141 | 0.99 | Excellent | 11 |
| CST3 | P01034 | 0.90 | Good | 5 |
| CX3CL1 | P78423 | 0.97 | Excellent | 11 |
| CXCL1 | P09341 | 0.20 | Poor | 39 |
| CXCL10 | P02778 | 0.98 | Excellent | 8 |
| CXCL8 | P10145 | 0.71 | Moderate | 41 |
| DDC | P20711 | 1.00 | Excellent | 9 |
| ENO2 | P09104 | 0.08 | Poor | 127 |
| FABP3 | P05413 | 0.99 | Excellent | 6 |
| FCN2 | Q15485 | 0.83 | Good | 9 |
| FGF2 | P09038 | 0.05 | Poor | 48 |
| FLT1 | P17948 | 0.79 | Good | 17 |
| FOLR1 | P15328 | 0.78 | Good | 12 |
| GDF15 | Q99988 | 0.98 | Excellent | 13 |
| GDI1 | P31150 | 0.64 | Moderate | 13 |
| GDNF | P39905 | 0.99 | Excellent | 7 |
| GFAP | P14136 | 0.98 | Excellent | 8 |
| GOT1 | P17174 | 0.95 | Excellent | 11 |
| HBA1 | P69905 | 0.99 | Excellent | 9 |
| HTT | P42858 | 0.11 | Poor | 38 |
| ICAM1 | P05362 | 0.96 | Excellent | 10 |
| IFNG | P01579 | 0.99 | Excellent | 12 |
| IGF1R | P08069 | 0.77 | Good | 9 |
| IGFBP7 | Q16270 | 0.96 | Excellent | 7 |
| IL10 | P22301 | 0.99 | Excellent | 5 |
| IL12p70 | P29459; P29460 | 0.98 | Excellent | 9 |
| IL13 | P35225 | 0.99 | Excellent | 7 |
| IL15 | P40933 | 0.98 | Excellent | 6 |
| IL16 | Q14005 | 0.10 | Poor | 54 |
| IL17A | Q16552 | 0.98 | Excellent | 13 |
| IL18 | Q14116 | 0.03 | Poor | 79 |
| IL1B | P01584 | 0.03 | Poor | 175 |
| IL2 | P60568 | 0.91 | Excellent | 14 |
| IL33 | O95760 | 0.99 | Excellent | 8 |
| IL4 | P05112 | 0.61 | Moderate | 29 |
| IL5 | P05113 | 1.00 | Excellent | 8 |
| IL6 | P05231 | 0.99 | Excellent | 9 |
| IL6R | P08887 | 0.73 | Moderate | 15 |
| IL7 | P13232 | 0.38 | Poor | 34 |
| IL9 | P15248 | 0.97 | Excellent | 22 |
| KDR | P35968 | 0.93 | Excellent | 9 |
| KLK6 | Q92876 | 0.77 | Good | 9 |
| MAPT | P10636 | 0.99 | Excellent | 8 |
| MDH1 | P40925 | 0.86 | Good | 35 |
| MME | P08473 | 0.99 | Excellent | 9 |
| MSLN | Q13421 | 0.97 | Excellent | 7 |
| NEFH | P12036 | 0.99 | Excellent | 12 |
| NEFL | P07196 | 0.99 | Excellent | 6 |
| NGF | P01138 | 0.95 | Excellent | 7 |
| NPTX1 | Q15818 | 0.98 | Excellent | 8 |
| NPTX2 | P47972 | 0.93 | Excellent | 8 |
| NPTXR | O95502 | 0.85 | Good | 12 |
| NPY | P01303 | 0.83 | Good | 13 |
| NRGN | Q92686 | 0.09 | Poor | 88 |
| Oligo-SNCA | P37840 | 0.79 | Good | 58 |
| PARK7 | Q99497 | 0.65 | Moderate | 7 |
| PDGFRB | P09619 | 0.95 | Excellent | 8 |
| PDLIM5 | Q96HC4 | 0.94 | Excellent | 6 |
| PGF | P49763 | 0.98 | Excellent | 6 |
| PGK1 | P00558 | 0.19 | Poor | 98 |
| POSTN | Q15063 | 0.94 | Excellent | 7 |
| PRDX6 | P30041 | 0.33 | Poor | 39 |
| PSEN1 | P49768 | 0.08 | Poor | 25 |
| pSNCA-129 | P37840 | 0.30 | Poor | 33 |
| pTau-181 | P10636 | 0.97 | Excellent | 8 |
| pTau-217 | P10636 | 0.95 | Excellent | 10 |
| pTau-231 | P10636 | 0.98 | Excellent | 6 |
| pTDP43-409 | Q13148 | 0.00 | Poor | 20 |
| PTN | P21246 | 0.94 | Excellent | 19 |
| REST | Q13127 | 0.98 | Excellent | 7 |
| RUVBL2 | Q9Y230 | 0.31 | Poor | 8 |
| S100A12 | P80511 | 0.14 | Poor | 155 |
| S100B | P04271 | 0.98 | Excellent | 8 |
| SAA1 | P0DJI8 | 0.99 | Excellent | 5 |
| SFRP1 | Q8N474 | 0.66 | Moderate | 81 |
| SFTPD | P35247 | 0.98 | Excellent | 8 |
| SLIT2 | O94813 | 0.98 | Excellent | 6 |
| SMOC1 | Q9H4F8 | 0.88 | Good | 14 |
| SNAP25 | P60880 | 0.32 | Poor | 5 |
| SNCA | P37840 | 0.31 | Poor | 34 |
| SNCB | Q16143 | 0.89 | Good | 9 |
| SOD1 | P00441 | 0.25 | Poor | 33 |
| SQSTM1 | Q13501 | 0.99 | Excellent | 13 |
| TAFA5 | Q7Z5A7 | 0.93 | Excellent | 11 |
| TARDBP | Q13148 | 0.00 | Poor | 103 |
| TEK | Q02763 | 0.94 | Excellent | 7 |
| TIMP3 | P35625 | 0.21 | Poor | 90 |
| TNF | P01375 | 0.96 | Excellent | 9 |
| TREM1 | Q9NP99 | 0.61 | Moderate | 18 |
| TREM2 | Q9NZC2 | 0.98 | Excellent | 7 |
| UBB | P0CG47 | 1.00 | Excellent | 5 |
| UCHL1 | P09936 | 0.85 | Good | 5 |
| VCAM1 | P19320 | 0.94 | Excellent | 6 |
| VEGFA | P15692 | 0.56 | Moderate | 9 |
| VEGFD | O43915 | 0.65 | Moderate | 14 |
| VGF | O15240 | 0.88 | Good | 15 |
| VSNL1 | P62760 | 0.99 | Excellent | 6 |
| YWHAG | P61981 | 0.76 | Good | 9 |
| YWHAZ | P63104 | 0.02 | Poor | 9 |

**Supplementary Table C:** Median percentage change (95% CI) in protein abundance (anti-logged data) relative to Protocol 1 (15 min, on ice), by protocol

| **Protein** | **P2 (15 min, RT)** | **P3 (60 min, ice)** | **P4 (60 min, RT)** | **P5 (6 h, RT)** | **P6 (24 h, RT)** |
| --- | --- | --- | --- | --- | --- |
| ACHE | −1 (−16 to +15) | +5 (−11 to +20) | +9 (−8 to +19) | +12 (+4 to +24) | +13 (+2 to +26) |
| AGRN | +3 (−16 to +10) | −2 (−8 to +7) | −5 (−8 to +9) | +6 (−4 to +13) | +7 (−10 to +14) |
| Aß38 | +17 (−17 to +41) | +8 (−22 to +32) | +4 (−10 to +67) | +222 (+46 to +465) | +274 (+130 to +664) |
| Aß40 | −3 (−16 to +26) | +7 (−19 to +26) | +15 (−10 to +28) | +44 (−3 to +72) | +31 (−25 to +93) |
| Aß42 | −12 (−20 to +10) | +8 (−6 to +29) | +1 (−11 to +25) | +1 (−8 to +17) | −25 (−51 to −5) |
| ANXA5 | +51 (−27 to +191) | +6 (−12 to +16) | −3 (−33 to +28) | +79 (+17 to +206) | +5643 (+2110 to +11046) |
| APOE | +2 (−2 to +21) | 0 (−7 to +3) | −1 (−5 to +19) | +9 (−1 to +20) | +27 (+3 to +46) |
| APOE4 | n/a* | n/a* | n/a* | n/a* | n/a* |
| ARSA | −1 (−35 to +48) | +21 (−5 to +64) | −16 (−42 to +24) | −6 (−22 to +58) | +90 (+8 to +147) |
| BACE1 | +3 (−9 to +12) | +9 (−11 to +16) | +5 (−1 to +11) | +8 (−3 to +19) | +11 (−2 to +18) |
| BASP1 | −5 (−13 to +15) | +1 (−8 to +10) | −6 (−14 to +19) | +7 (−14 to +13) | −10 (−25 to +8) |
| BD-MAPT | +1 (−9 to +13) | +1 (−3 to +11) | +4 (−2 to +12) | +5 (−1 to +15) | +12 (−1 to +20) |
| BDNF | +1794 (+485 to +3056) | −35 (−57 to +51) | +2839 (+1095 to +5789) | +7667 (+5196 to +16002) | +12533 (+8363 to +31443) |
| BD-pTau-181 | +5 (−3 to +17) | +2 (−4 to +7) | +3 (−2 to +14) | +9 (+2 to +19) | +10 (0 to +17) |
| BD-pTau-217 | +8 (−3 to +12) | +3 (−7 to +21) | +8 (−1 to +15) | +9 (0 to +20) | +8 (+1 to +22) |
| BD-pTau-231 | +3 (0 to +8) | −2 (−3 to +9) | +3 (−1 to +6) | +5 (−4 to +12) | +4 (−2 to +8) |
| CALB2 | +8 (−4 to +21) | +12 (−13 to +26) | +9 (−6 to +44) | +33 (+2 to +61) | +46 (+13 to +80) |
| CCL11 | −1 (−6 to +19) | +5 (−4 to +16) | +5 (+1 to +17) | +10 (+5 to +15) | +7 (−2 to +23) |
| CCL13 | +2 (−14 to +31) | +4 (−18 to +23) | +4 (−16 to +37) | +21 (−5 to +68) | +32 (+11 to +117) |
| CCL17 | +69 (+15 to +130) | 0 (−16 to +12) | +100 (+14 to +169) | +193 (+80 to +496) | +269 (+154 to +669) |
| CCL2 | −6 (−17 to +1) | +3 (−7 to +7) | −14 (−31 to 0) | −37 (−51 to −26) | −37 (−55 to −12) |
| CCL22 | −1 (−6 to +12) | −2 (−4 to +7) | +11 (0 to +18) | +14 (+3 to +25) | +14 (0 to +20) |
| CCL26 | +108 (+85 to +125) | −3 (−15 to +13) | +83 (+73 to +112) | +116 (+89 to +175) | +139 (+111 to +260) |
| CCL3 | −9 (−20 to +4) | −3 (−12 to +9) | −13 (−26 to +4) | −9 (−24 to +4) | −12 (−19 to −4) |
| CCL4 | 0 (−9 to +5) | −5 (−12 to +13) | −1 (−8 to +14) | +14 (−4 to +37) | +29 (+9 to +51) |
| CD40LG | +42 (+16 to +73) | −22 (−35 to +6) | +44 (−4 to +90) | +1064 (+317 to +2874) | +3498 (+1413 to +10912) |
| CD63 | 0 (−11 to +13) | +1 (−9 to +9) | +4 (−3 to +14) | +7 (+3 to +16) | +11 (+6 to +22) |
| CHI3L1 | +1 (−12 to +11) | −1 (−13 to +10) | +3 (−10 to +8) | +4 (−7 to +13) | +7 (−4 to +17) |
| CHIT1 | +3 (−12 to +15) | 0 (−12 to +10) | +7 (−8 to +15) | +7 (−9 to +25) | +36 (+10 to +44) |
| CNTN2 | −14 (−25 to +27) | 0 (−15 to +18) | +16 (−29 to +31) | −7 (−32 to +25) | −5 (−21 to +49) |
| CRH | −15 (−17 to +1) | 0 (−28 to +20) | −3 (−18 to +8) | −16 (−29 to +5) | −25 (−37 to −5) |
| CRP | −2 (−4 to +23) | +4 (−16 to +13) | +9 (−6 to +26) | +7 (−19 to +32) | +3 (−20 to +40) |
| CSF2 | −3 (−11 to +4) | +3 (−5 to +6) | −7 (−12 to +9) | −15 (−22 to −5) | −22 (−30 to −10) |
| CST3 | 0 (−7 to +7) | +1 (−8 to +9) | +3 (0 to +15) | +5 (−1 to +8) | +7 (−3 to +14) |
| CX3CL1 | −1 (−8 to +3) | −1 (−6 to +1) | −2 (−6 to 0) | −11 (−18 to −7) | −24 (−29 to −18) |
| CXCL1 | +99 (+9 to +228) | +1 (−19 to +11) | +19 (−24 to +158) | +63 (−13 to +213) | +76 (−2 to +252) |
| CXCL10 | −4 (−15 to +12) | +1 (−8 to +7) | +2 (−13 to +8) | +1 (−7 to +14) | +1 (−6 to +16) |
| CXCL8 | −12 (−21 to −5) | −5 (−18 to +15) | −47 (−61 to −34) | −64 (−76 to −36) | −52 (−63 to −23) |
| DDC | −4 (−12 to +4) | 0 (−6 to +5) | −1 (−13 to +2) | −9 (−16 to 0) | −16 (−26 to −2) |
| ENO2 | +15 (−6 to +40) | −5 (−11 to +7) | +24 (+11 to +64) | +200 (+118 to +281) | +952 (+761 to +1117) |
| FABP3 | −1 (−7 to +8) | −3 (−9 to +4) | +1 (−6 to +9) | +6 (−7 to +18) | +4 (−7 to +16) |
| FCN2 | +4 (−8 to +18) | −1 (−13 to +23) | −2 (−9 to +5) | +7 (−12 to +17) | −3 (−14 to +11) |
| FGF2 | +11 (−47 to +115) | −21 (−45 to +12) | +24 (−48 to +49) | +63 (−1 to +238) | +40 (−10 to +322) |
| FLT1 | −4 (−16 to +1) | −8 (−16 to +5) | −3 (−9 to +2) | −21 (−31 to −15) | −32 (−42 to −20) |
| FOLR1 | −3 (−16 to +11) | 0 (−2 to +13) | +3 (−15 to +19) | +8 (−12 to +18) | +6 (−3 to +37) |
| GDF15 | −4 (−12 to +16) | +2 (−7 to +31) | +2 (−6 to +6) | −5 (−11 to 0) | −24 (−30 to −14) |
| GDI1 | +2 (−18 to +25) | −10 (−21 to +12) | −4 (−9 to +11) | −4 (−19 to +3) | +9 (−6 to +14) |
| GDNF | −3 (−10 to +6) | −2 (−11 to +9) | −2 (−6 to +7) | −1 (−8 to +2) | −7 (−12 to −1) |
| GFAP | −3 (−12 to +4) | −3 (−9 to +6) | −3 (−14 to +13) | −4 (−11 to +14) | −4 (−11 to +10) |
| GOT1 | −2 (−21 to +27) | −7 (−17 to +11) | −11 (−14 to +13) | −3 (−18 to +25) | +11 (−16 to +21) |
| HBA1 | −3 (−13 to +7) | −1 (−12 to +11) | −6 (−20 to +11) | +3 (−8 to +24) | +7 (−5 to +14) |
| HTT | −2 (−27 to +103) | +9 (−24 to +49) | −15 (−28 to +6) | +44 (−10 to +118) | +34 (−10 to +120) |
| ICAM1 | −4 (−9 to +14) | −3 (−14 to +13) | −2 (−11 to +9) | +4 (−11 to +17) | +6 (−12 to +14) |
| IFNG | +2 (−3 to +20) | +4 (−8 to +13) | +7 (−8 to +11) | +7 (−6 to +32) | −9 (−24 to −1) |
| IGF1R | 0 (−8 to +7) | +6 (−3 to +19) | +8 (−2 to +20) | +7 (−1 to +22) | +8 (−2 to +20) |
| IGFBP7 | 0 (−10 to +14) | −3 (−16 to +9) | +5 (−10 to +10) | +2 (−10 to +17) | +5 (−12 to +11) |
| IL10 | −2 (−7 to +3) | −1 (−5 to +5) | +4 (−1 to +7) | 0 (−2 to +12) | −3 (−12 to +3) |
| IL12p70 | +1 (−12 to +11) | −5 (−11 to +1) | +4 (−5 to +12) | +3 (−9 to +11) | +6 (−6 to +18) |
| IL13 | +3 (−9 to +8) | 0 (−11 to +7) | +3 (−1 to +13) | +7 (−8 to +17) | +5 (+2 to +17) |
| IL15 | +3 (−5 to +7) | +2 (−2 to +11) | +1 (−2 to +18) | +3 (−4 to +6) | −2 (−9 to +6) |
| IL16 | +6 (−3 to +8) | +3 (−8 to +7) | +7 (+3 to +14) | +9 (+4 to +24) | +180 (+86 to +348) |
| IL17A | −1 (−15 to +15) | 0 (−5 to +10) | +2 (−4 to +19) | −2 (−11 to +5) | −27 (−33 to −5) |
| IL18 | −2 (−10 to +10) | −1 (−7 to +6) | +1 (−4 to +7) | +6 (+3 to +9) | +310 (+208 to +787) |
| IL1B | +8 (−30 to +40) | +6 (−23 to +27) | −4 (−17 to +27) | +51 (−35 to +108) | +2081 (+354 to +4859) |
| IL2 | −8 (−26 to +15) | +7 (−15 to +23) | +16 (−12 to +20) | +10 (−16 to +36) | −1 (−16 to +25) |
| IL33 | −3 (−13 to +14) | 0 (−12 to +21) | 0 (−9 to +17) | +1 (−9 to +9) | −4 (−11 to +11) |
| IL4 | +31 (−20 to +112) | −17 (−27 to +18) | +14 (−29 to +47) | +40 (−18 to +96) | +75 (−8 to +112) |
| IL5 | 0 (−16 to +19) | +1 (−6 to +16) | +5 (−7 to +16) | +2 (−12 to +14) | +5 (−14 to +14) |
| IL6 | −2 (−6 to +7) | +1 (−3 to +8) | −2 (−4 to +7) | −9 (−13 to −6) | −10 (−21 to −3) |
| IL6R | −4 (−29 to +44) | 0 (−12 to +14) | +6 (−11 to +29) | +4 (−13 to +24) | +10 (−8 to +40) |
| IL7 | +47 (−10 to +142) | −24 (−32 to −12) | +22 (−26 to +130) | +22 (−25 to +90) | +101 (−9 to +179) |
| IL9 | +15 (−19 to +34) | +1 (−23 to +9) | +26 (−4 to +55) | +43 (−3 to +67) | +50 (+35 to +109) |
| KDR | −1 (−21 to +4) | 0 (−17 to +9) | −6 (−14 to +23) | +1 (−12 to +8) | +7 (−9 to +22) |
| KLK6 | −8 (−11 to +2) | +2 (−13 to +8) | −1 (−14 to +12) | +8 (−10 to +16) | −4 (−10 to +9) |
| MAPT | +3 (−11 to +11) | +3 (−5 to +17) | +5 (+1 to +21) | +4 (+1 to +21) | +13 (−1 to +24) |
| MDH1 | +10 (−14 to +39) | +2 (−6 to +35) | −8 (−27 to +4) | +9 (−19 to +22) | +63 (+24 to +146) |
| MME | +3 (−3 to +19) | +3 (−4 to +8) | 0 (−4 to +18) | +9 (−3 to +15) | +7 (−3 to +24) |
| MSLN | +4 (−13 to +7) | +1 (−12 to +5) | +3 (−3 to +11) | +9 (−8 to +14) | +5 (−6 to +11) |
| NEFH | +1 (−12 to +9) | −2 (−10 to +3) | −3 (−13 to +9) | −8 (−16 to +3) | −15 (−32 to −3) |
| NEFL | −2 (−5 to +6) | +1 (−9 to +9) | +5 (−3 to +13) | +2 (−1 to +7) | +4 (−2 to +12) |
| NGF | −2 (−10 to +9) | +3 (−1 to +12) | +8 (+1 to +14) | +6 (+1 to +14) | −2 (−13 to +9) |
| NPTX1 | +3 (−17 to +14) | −1 (−5 to +6) | +2 (−9 to +6) | 0 (−6 to +12) | +4 (−5 to +18) |
| NPTX2 | +6 (−7 to +19) | +3 (−5 to +5) | +5 (−7 to +16) | +7 (−8 to +21) | +7 (−10 to +20) |
| NPTXR | 0 (−19 to +10) | +6 (−20 to +15) | +5 (−14 to +23) | −1 (−6 to +25) | +8 (0 to +22) |
| NPY | −1 (−10 to +37) | +7 (−13 to +15) | +14 (−4 to +22) | +17 (−7 to +31) | −5 (−31 to +11) |
| NRGN | −1 (−69 to +226) | −30 (−56 to +35) | −13 (−67 to +15) | +73 (−3 to +365) | +143 (−7 to +1299) |
| Oligo-SNCA | +4 (−38 to +219) | −4 (−40 to +250) | −18 (−57 to +143) | +13 (−36 to +217) | +102 (−16 to +316) |
| PARK7 | 0 (−5 to +9) | +3 (−5 to +14) | 0 (−11 to +5) | +7 (−3 to +10) | +13 (+4 to +19) |
| PDGFRB | −6 (−16 to +12) | +1 (−9 to +13) | +3 (−9 to +7) | +3 (−8 to +14) | 0 (−4 to +17) |
| PDLIM5 | +1 (−9 to +13) | 0 (−12 to +4) | +5 (−6 to +9) | +3 (−4 to +12) | −5 (−15 to +4) |
| PGF | −3 (−9 to +2) | +1 (−6 to +10) | +1 (−8 to +5) | 0 (−4 to +8) | +7 (+3 to +14) |
| PGK1 | −2 (−27 to +46) | −4 (−21 to +35) | −21 (−37 to +14) | +19 (−26 to +47) | +387 (+100 to +1167) |
| POSTN | −4 (−10 to +7) | +1 (−9 to +4) | +1 (−9 to +13) | +2 (−10 to +11) | +4 (−7 to +14) |
| PRDX6 | −2 (−29 to +59) | +14 (−33 to +84) | −11 (−59 to +44) | −29 (−36 to +121) | +29 (−10 to +67) |
| PSEN1 | +8 (−7 to +23) | +5 (−2 to +10) | +13 (0 to +24) | +17 (+9 to +54) | +55 (+46 to +126) |
| pSNCA-129 | −2 (−40 to +46) | +16 (−23 to +69) | −23 (−38 to +15) | −5 (−27 to +43) | +8 (−27 to +94) |
| pTau-181 | +5 (−6 to +9) | +7 (−3 to +11) | +3 (−1 to +16) | +10 (+4 to +21) | +13 (+2 to +25) |
| pTau-217 | +4 (−8 to +20) | +1 (0 to +16) | +6 (−1 to +24) | +9 (−5 to +29) | +11 (−4 to +25) |
| pTau-231 | +4 (−7 to +7) | 0 (−4 to +5) | +4 (−5 to +9) | +3 (−4 to +17) | +2 (−3 to +16) |
| pTDP43-409 | +3 (−8 to +11) | +3 (−3 to +26) | +6 (−3 to +17) | +11 (+3 to +26) | +48 (+42 to +162) |
| PTN | +12 (−7 to +61) | +5 (−15 to +61) | +8 (+1 to +59) | +24 (+1 to +72) | +33 (−5 to +60) |
| REST | +4 (−5 to +14) | −1 (−9 to +6) | 0 (−6 to +10) | +5 (−9 to +11) | −3 (−8 to +10) |
| RUVBL2 | +1 (−5 to +7) | +4 (−2 to +10) | −7 (−8 to +3) | +1 (−4 to +8) | 0 (−6 to +23) |
| S100A12 | +5 (−14 to +27) | +5 (−7 to +21) | +19 (−2 to +45) | +39 (+14 to +98) | +2247 (+339 to +3704) |
| S100B | −5 (−8 to +2) | −1 (−6 to +7) | −7 (−14 to +10) | −8 (−17 to 0) | +1 (−7 to +12) |
| SAA1 | 0 (−7 to +2) | −2 (−3 to +8) | −2 (−4 to +7) | +2 (−3 to +10) | −6 (−12 to +6) |
| SFRP1 | +32 (+7 to +153) | −15 (−25 to −9) | +68 (+7 to +193) | +232 (+35 to +530) | +424 (+151 to +593) |
| SFTPD | +6 (−8 to +10) | 0 (−15 to +10) | −3 (−10 to +12) | +4 (−10 to +17) | +13 (−8 to +24) |
| SLIT2 | 0 (−3 to +5) | +1 (−7 to +9) | +5 (−4 to +9) | +6 (+3 to +14) | +7 (+2 to +11) |
| SMOC1 | −5 (−17 to +16) | +2 (−12 to +10) | −13 (−21 to +7) | −7 (−27 to −2) | −28 (−38 to −9) |
| SNAP25 | 0 (−8 to +10) | −2 (−4 to +14) | +3 (0 to +12) | +7 (+1 to +16) | +5 (0 to +12) |
| SNCA | +7 (−41 to +27) | +39 (−25 to +73) | −24 (−44 to +17) | +27 (−26 to +55) | +17 (−13 to +115) |
| SNCB | +8 (−4 to +16) | +9 (−2 to +15) | +3 (−1 to +14) | +13 (−3 to +25) | +12 (+1 to +26) |
| SOD1 | +15 (−44 to +52) | +13 (−22 to +94) | −40 (−53 to +14) | −29 (−46 to +26) | +10 (−31 to +53) |
| SQSTM1 | +1 (−15 to +23) | −4 (−17 to +18) | −4 (−13 to +14) | +15 (+1 to +24) | +16 (+9 to +28) |
| TAFA5 | −5 (−9 to +18) | +1 (−18 to +23) | +10 (−12 to +31) | +6 (−4 to +23) | +3 (−6 to +19) |
| TARDBP | +24 (−32 to +164) | +2 (−23 to +37) | −4 (−39 to +20) | +30 (+2 to +137) | +450 (+350 to +907) |
| TEK | +7 (−8 to +14) | −3 (−6 to +6) | +5 (−7 to +11) | +4 (−4 to +17) | +4 (−1 to +16) |
| TIMP3 | +49 (+12 to +360) | +6 (−6 to +18) | +161 (+11 to +873) | +571 (+198 to +1425) | +1213 (+276 to +2280) |
| TNF | −1 (−5 to +7) | +1 (−3 to +6) | +9 (0 to +18) | +13 (+6 to +35) | +23 (+16 to +33) |
| TREM1 | +14 (+1 to +22) | +1 (−9 to +5) | +8 (0 to +16) | +14 (+11 to +26) | +53 (+38 to +72) |
| TREM2 | −1 (−12 to +4) | −4 (−18 to +10) | −2 (−11 to +3) | +6 (−9 to +14) | −1 (−11 to +12) |
| UBB | +3 (−6 to +10) | +3 (−8 to +7) | +5 (+2 to +10) | +3 (−2 to +13) | +1 (−6 to +11) |
| UCHL1 | −3 (−8 to +3) | −1 (−3 to +8) | +5 (−5 to +10) | +5 (−3 to +9) | +3 (−2 to +14) |
| VCAM1 | +2 (−4 to +9) | −6 (−11 to +3) | −1 (−6 to +7) | −1 (−5 to +7) | −4 (−9 to +2) |
| VEGFA | +3 (−2 to +22) | −3 (−9 to +5) | +14 (0 to +25) | +9 (−4 to +34) | +24 (+1 to +38) |
| VEGFD | −2 (−23 to +17) | −3 (−8 to +11) | −4 (−17 to +22) | +10 (−15 to +17) | +25 (−11 to +39) |
| VGF | +4 (−11 to +63) | −6 (−20 to +114) | +5 (−18 to +52) | +14 (−11 to +51) | −2 (−17 to +42) |
| VSNL1 | −3 (−8 to +2) | 0 (−7 to +7) | −2 (−6 to +6) | −4 (−7 to +2) | −5 (−8 to −1) |
| YWHAG | −4 (−7 to +2) | +3 (−5 to +18) | +3 (−11 to +15) | +8 (−3 to +15) | +9 (−1 to +23) |
| YWHAZ | −1 (−12 to +7) | +2 (−5 to +28) | +5 (−10 to +13) | +2 (−5 to +14) | +1 (−5 to +10) |

For each participant, the anti-logged value at each protocol was divided by that participant’s Protocol 1 value; the median of these ratios across the 13 participants is shown as a percentage change, with 95% CI. RT = room temperature. *APOE4 is not reported as 7/13 participants had an NPQ of 0 at Protocol 1 (non-carriers), so ratios are not interpretable.
